# Unsupervised ECG-derived electrical phenotypes reveal distinct physiological states, genetic profiles and cardiovascular risk trajectories

**DOI:** 10.64898/2026.12.04.26369368

**Authors:** Josseline Madrid, William J Young, Mihir M. Sanghvi, Steffen E. Petersen, Patricia B Munroe, Ana Mincholé, Julia Ramírez

## Abstract

**Aims:** The ECG is routinely used for cardiovascular assessment, but conventional interpretation relies on predefined indices that may miss multidimensional electrical patterns. We aimed to identify ECG-derived electrical phenotypes in individuals without prevalent cardiovascular disease, evaluate their associations with incident outcomes, and assess their clinical, anatomical, and genetic profiles.

**Methods:** We derived 277 ECG features from resting 12-lead ECGs in 67,434 UK Biobank participants without prevalent cardiovascular disease. ECG phenotypes were identified using clustering and quantified with continuous scores derived from a machine-learning classification framework. Phenotypes were characterised using clinical variables, cardiac magnetic resonance (CMR) measures, genome-wide association analyses, heritability, pathway enrichment, polygenic risk scores, and Cox models for incident cardiovascular outcomes.

**Results:** Four ECG clusters were identified: *Deep S-wave, Ventricular heterogeneity, Prominent T-wave,* and *Wide-QRS*. In survival models, higher scores for *Ventricular heterogeneity* were associated with increased risk of cardiomyopathy (hazard ratio [95% confidence interval]: 4.2 [2.6-6.9]) and heart failure (2.2 [1.7-2.8]). Higher *Wide-QRS* scores were associated with conduction disease (3.1 [2.7-3.5]), cardiomyopathy (1.8 [1.2-2.8]), and the strongest CMR associations. Higher *Deep S-wave* and *Prominent T-wave* scores showed lower-risk profiles, including lower ischemic heart disease risk for *Deep S-wave* (0.8 [0.7-0.9]). Phenotypes were heritable (10-17%) and associated with 15-35 loci.

**Conclusion:** Four ECG-driven phenotypes captured distinct cardiovascular risk trajectories and biological pathways, supporting ECG-derived phenotyping as a potential framework for early cardiovascular risk stratification and preventive cardiology targeting individuals with high scores within the high-risk phenotypes. External validation is required in independent populations and patient cohorts.

**Highlights:**

- In 54,137 UK Biobank participants without prevalent cardiovascular disease, unsupervised machine learning identified four ECG-derived electrical phenotypes from 277 advanced 12-lead ECG features.
- Higher continuous scores for the Ventricular heterogeneity and Wide-QRS phenotypes were associated with higher incident cardiovascular risk, particularly cardiomyopathy, heart failure, and conduction disease.
- Higher scores for the Deep S-wave and Prominent T-wave phenotypes showed lower-risk associations, with Deep S-wave showing a specific association with lower ischemic heart disease risk.
- Genetic analyses showed modest heritability and phenotype-specific loci, supporting biological relevance but not establishing causal mechanisms.

## 1. Introduction

The resting 12-lead electrocardiogram (ECG) provides a non-invasive measure of cardiac electrical function and is widely used for cardiovascular risk assessment and diagnosis^1^. Variability in ECG indices, including intervals^2^, axes^3^, voltage criteria and advanced morphological features^4^, provides insight into cardiac structure, function and cardiovascular risk in both patient and general populations^5^. However, most studies have focused on individual ECG measures (e.g., QT interval), overlooking their interactions and subtle waveform variations that reflect the convergence of multiple physiological processes^1^.

Unsupervised data-driven approaches can integrate multiple features across the entire ECG to uncover latent (or hidden) electrical phenotypes^6^, enabling a more comprehensive representation of electrophysiological variation between individuals. Studies applying these methods in patients with prevalent cardiovascular disease (CVD) have identified latent ECG phenotypes associated with arrhythmic risk^7,8^, heart failure^2^, atherosclerotic disease^9^, and cardiac imaging-derived characteristics^8^. Recent work has also established their association with genetic variation providing new biological insights^10^. Nevertheless, most studies have been conducted in heterogeneous populations including individuals with established CVD^10^, where disease-related electrical and structural alterations may drive the clustering patterns.

Whether unsupervised ECG phenotyping can reveal latent electrical profiles in individuals without prevalent CVD remains largely unexplored. Identifying such phenotypes could improve our understanding of the relationships between cardiac electrophysiology, anatomy, function, incident cardiovascular risk, and may inform future studies of ECG-based risk stratification for primary prevention strategies. Furthermore, genetic characterization of the derived phenotypes may help assess whether these data-driven ECG profiles show distinct genetic architecture and pathway enrichment consistent with biological relevance.

We hypothesized that individuals without prevalent CVD exhibit distinct ECG morphologies that are associated with differences in cardiovascular risk, cardiac structure and function, and genetic architecture. Accordingly, we aimed to identify ECG-derived electrical phenotypes in a CVD-free UK Biobank population using unsupervised machine learning; to characterize their clinical, CMR, and genetic profiles; and to evaluate their associations with incident cardiovascular outcomes. Genetic analyses were used to assess biological relevance and genetic architecture, rather than to infer causal mechanisms.

## 2. Methods

### 2.1 Study population and follow-up

The UK Biobank (UKB) is a large population-based prospective cohort including over 500,000 participants with extensive phenotypic and genotypic characterization^11^. The UKB imaging study (UKB-IMG) collected standard 10-second 12-lead resting ECGs, cardiac magnetic resonance (CMR) data, demographic information and linked electronic health records for 67,434 participants (at the moment of this study), with a median follow-up of 4 years. The UKB study received ethical approval from the North West Multi-Centre Research Ethics Committee^11^. This work was performed under UKB application number 2964.

Participants with prevalent CVD at the time of ECG acquisition or those with missing covariates required for subsequent adjustment were excluded (**Figure 1**). CVD was defined using International Classification of Diseases ninth (ICD-9) and tenth (ICD-10) revision codes and Office of Population Censuses and Surveys Classification of Surgical Operations and Procedures Fourth Revision codes (OPCS4) ^12^ (**Supplementary Table 1**).

**Figure 1.**
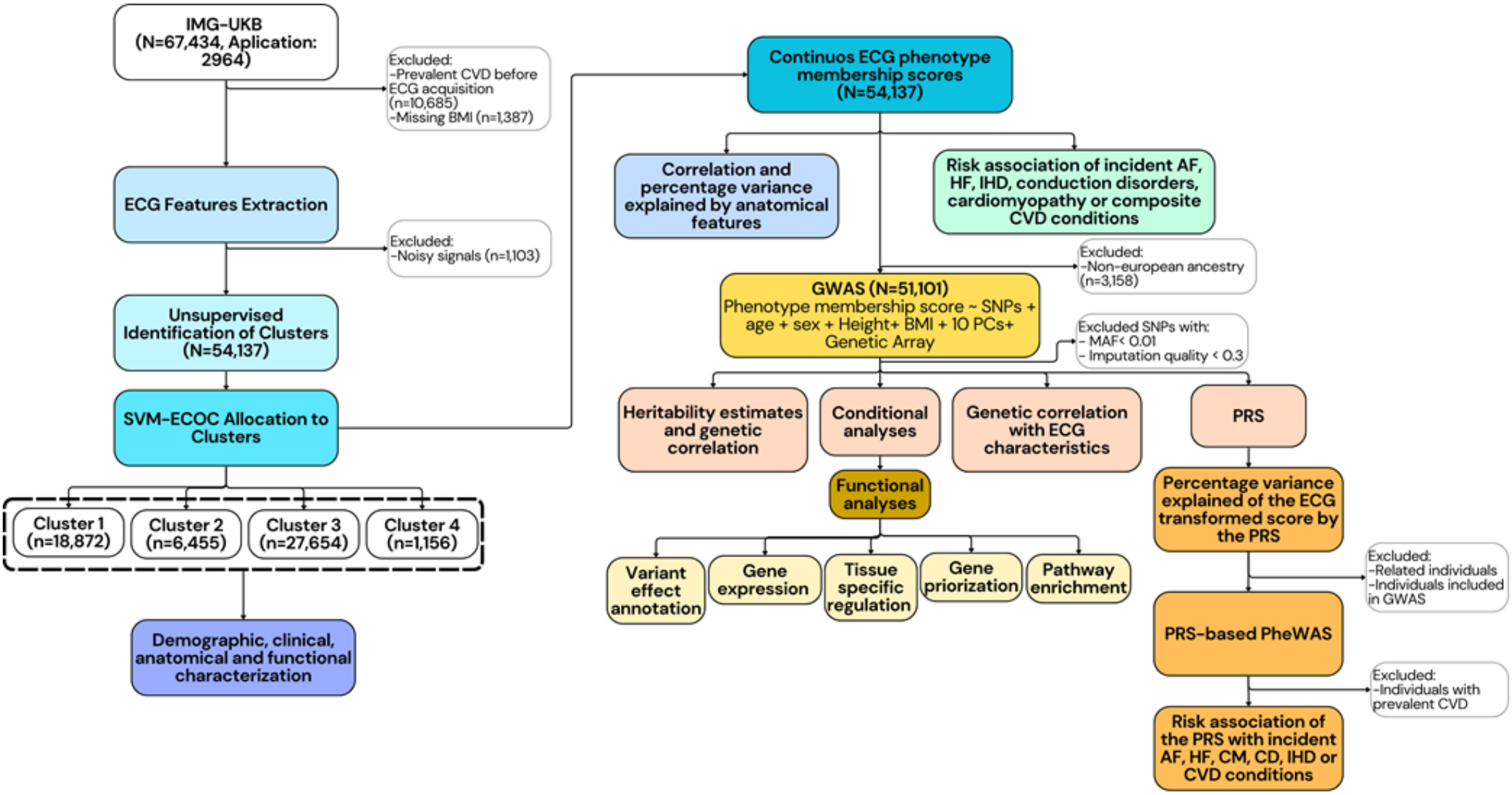
Outline of the study design. IMG-UKB, imaging study in the UK Biobank. CVD, cardiovascular diseases. BMI, body mass index. ECG, electrocardiogram. SVM-ECOC, Error-correcting output codes framework with support vector machines. GWAS, genome wide association studies. SNPs, single nucleotide polymorphysms. MAF, minor allele frequency. PHEWAS, phenome wide association studies.

### 2.2 ECG and CMR analysis and parameter calculation

All ECG signals were processed using custom software implemented in MATLAB R2022b (MathWorks Inc.) as described in ^2^ to derive a signal-averaged median beat for each of the 12 leads. Signals with significant electrode artefacts, ectopic beats or low correlation with the median beat were excluded. Subsequently, a wavelet-based delineator ^13^ was used to determine the start and end points of ECG waves in each median heartbeat.

Based on prior evidence linking ECG indices with cardiovascular events, we calculated established temporal^2,4,14^ and spatial indices (including QRS-T angle ^3^ and P-wave vectorcardiogram (VCG) loop characteristics^15^, see all indices in **Supplementary Table 2**). Spatial indices were derived from orthogonal X, Y, and Z leads reconstructed from the 12-lead signal-averaged beat using Kors’ regression matrix. In total, 27 per-lead ECG indices and 8 spatial ECG indices were obtained, making a total of 332 ECG indices per individual. All ECG indices were quality-controlled using descriptive and graphical inspection, and those values outside physiologically plausible clinical ranges were excluded.

CMR parameters were available for 43,569 participants, including anatomical (volume, mass and wall thickness) and functional (ejection fraction and myocardial strain) parameters as previously described ^16^.

### 2.3 Unsupervised clustering and derivation of ECG phenotypes

ECG indices with high pairwise Spearman correlation (r^2^>0.8) or more than 10% missing values were excluded. Missing values in the remaining indices were imputed using k-nearest neighbours (KNN, ‘VIM’ R package ^17^) with the five most similar observations. Each ECG index was adjusted for age, sex and body mass index (BMI) using multivariable linear regression, and standardized residuals (z-scores) were used in all subsequent analyses. The optimal number of clusters was determined using the elbow method^18^. Unsupervised ‘k-means’ clustering was then applied to the standardized ECG residuals to identify distinct clusters and their centroids.

Cluster labels were used to train a multiclass support vector machine with error-correcting output codes (SVM-ECOC)^19^, using 80% of the dataset for training and 20% for testing. For each individual the model yielded both a continuous membership score for every cluster (range −2 to 0, where values closer to 0 indicate greater proximity to the cluster and stronger phenotype expression^19^) and a discrete phenotype category. These continuous membership scores were used as quantitative representations of ECG phenotypes in all downstream analyses (risk and genetic associations) and represent the proximity of an individual to each cluster. In contrast, the discrete phenotype categories were used exclusively for descriptive characterization of ECG morphology, baseline characteristics, and CMR profiles.

To reduce model complexity while preserving classification performance, a minimal subset of ECG indices was selected using feature importance analysis ^20^ (‘randomForest’ R package, **Supplementary Table 3**), targeting sensitivity and specificity ≥80%. Model performance was evaluated using sensitivity, specificity and F1-score. All clustering and classification models were implemented in MATLAB R2022b. The overall workflow is illustrated in **Supplementary Figure 1A**, with additional methodological details provided in the **Supplementary Materials**.

### 2.4 Correlation of ECG phenotypes with clinical and CMR parameters

To characterize the ECG phenotypes, we evaluated the distributions s of ECG indices, cardiovascular risk factors (age, sex, diabetes prevalence, smoking status, alcohol consumption, BMI, systolic and diastolic blood pressure [SBP, DBP]) and ventricular CMR measures. Continuous variables were compared using Kruskal-Wallis tests and are presented as medians with interquartile ranges (IQR), whereas categorical variables were compared using Chi-square tests and are presented as counts and percentages. P-values were adjusted for multiple comparisons using a Bonferroni correction. In parallel, Spearman correlations were used to evaluate associations between continuous membership scores and clinical or CMR measures. To evaluate the proportion of variance in membership scores explained by anatomical features, we fitted multivariable linear regression models using ventricular CMR measures as the independent variables. Model performance was reported using the explained variance (R²), mean absolute error (MAE), and root mean squared error (RMSE). Representative median beats were derived for each lead to characterize phenotype-specific ECG morphology, and VCG plots were generated to illustrate spatial electrical heterogeneity differences.

### 2.5 Association of ECG phenotypes with incident cardiovascular events

Incident atrial fibrillation (AF), heart failure (HF), conduction disorders, ischemic heart disease (IHD), cardiomyopathy and composite CVD were evaluated as outcomes defined using ICD-10 and OPCS4 codes (**Supplementary Table 1)**. For all survival analyses, time at risk was calculated from the date of ECG acquisition until the first incident event, death, loss to follow-up, or end of available linked health record follow-up, whichever occurred first. Associations between membership scores of ECG phenotypes and each outcome were assessed using univariable and multivariable Cox proportional hazards models. The multivariable adjustment set was selected based on established cardiovascular risk factors to control for potential confounding, and comprised age, sex, BMI, diabetes, alcohol consumption, and smoking status. Missing values (<10%) were imputed using KNN. Hazard ratios (HR) are expressed per unit increase in the continuous phenotype scores to preserve statistical power and the quantitative spectrum of the data. Therefore, the HR represents the association between higher membership score, indicating stronger proximity to a given ECG phenotype, and incident cardiovascular disease. Hazard ratios, 95% confidence intervals (CI) and Bonferroni-corrected p-values (P < 0.008) were reported. Statistical analyses were performed in R (version 4.2.2).

### 2.6 Genetic and bioinformatics analyses

To explore the genetic architecture of each ECG phenotype, genome-wide association studies (GWAS) were performed after applying rank-based inverse-normal transformation to membership scores. Each GWAS was performed in 51,101 individuals of European ancestry using REGENIE (version 3.3) ^21^ with Trans-Omics for Precision Medicine (TOPmed)-imputed genotype data ^22^ under an additive mixed linear model, adjusting for age, sex, BMI, height, genotyping array (UK Biobank/UK BiLEVE), and 10 genetic principal components. After quality control of genotyped data^23^, heritability and genetic correlations between latent ECG phenotype scores were estimated using linkage disequilibrium (LD) score regression software^24,25^. Genetic correlations were also evaluated with classical ECG measures PR, QRS and QT intervals using previously published summary statistics^26,27^. The LD score regression intercept was used to estimate the amount of inflation due to confounding rather than polygenicity. GWAS summary statistics were visualized using quantile-quantile (QQ) plots and circular Manhattan plots (generated using the ‘qqman’, ‘circlize’ and ‘ComplexHeatmap’^28^ R packages). Significant loci were defined as regions within ±500 kilobases (kb) around lead single nucleotide variants (SNVs, *P*<5×10^−8^), with boundaries further refined based on variants in LD with the lead SNV (r^2^ > 0.1). Conditional analyses were performed to identify secondary independent signals ^29^ (GCTA, version 1.94.1^30^). Quality control and additional details are explained in **Supplementary Materials**.

Candidate genes were prioritised using an integrative scoring approach combining multiple sources of evidence (each source scoring as one point): proximity to the lead SNV (within ±50kb and at r^2^> 0.8 of the lead SNV and secondary signals, ‘Biocmanager’ R package^31^, v3.20), presence of coding variants with moderate or high functional impact (annotated using the ‘Ensembl Variant Effect Predictor software’ (VEP)^32^ v105.0), polygenic priority scores (PoPS)^33^, colocalization with expressed quantitative trait locus (eQTL^34^) in the left ventricle (LV), aortic artery, coronary artery and atrial appendage tissues (Genotype-Tissue Expression, v10 database^35^), Hi-C long-range chromatin interactions in aorta, right atrium, left and right ventricles^36^, and established biological association to cardiac function and disease mechanisms as documented in the GeneCards and OMIM databases ^37,38^. Gene set enrichment analyses (GSEA) were conducted using the R package ‘ClusterProfiler’^39^ (v4.14.6) for the Kyoto encyclopaedia of genes and genomes (KEGG) pathways and gene ontology (GO) biological processes.

Latent ECG phenotype polygenic risk scores (PRS) were calculated with PRSice ^40^ using lead and secondary independent variants in unrelated individuals of European ancestry without prevalent CVD and not included in the GWAS (N=348,671, median follow up time: 14 years). PRSs were standardized and tested for association with incident AF, HF, conduction disorders, IHD, cardiomyopathy, and composite CVD in Cox-proportional hazards models adjusted for age, sex, BMI, diabetes, alcohol consumption, 10 genetic principal components and smoking status. The proportion of variance in membership scores explained by the corresponding PRS was evaluated using linear regression models. Finally, to determine association of each PRS with other clinical conditions using a hypothesis-free approach, we performed a Phenome Wide Association Study (PheWAS)^41^ (**Supplementary Materials)**.

## 3. Results

### 3.1 Population characteristics and baseline demographics

The study population comprised 54,137 individuals without prevalent CVD. The median [IQR] age was 65 [12] years, with 45.9% males. The median BMI was 25.8 kg/m^2^, and median SBP/DBP values were 139/79 mmHg, respectively (**Table 1**).

**Table 1.** Clinical characteristics and incidence of cardiovascular events for individuals allocated to each cluster according to their ECG phenotype.

| **Characteristic** | **All<br>(N=54,137)** | **Deep<br>S-wave<br>cluster<br>(N=18,872)** | **Ventricular<br>heterogeneity<br>cluster<br>(N=6,455)** | **Prominent<br>T-wave<br>cluster<br>(N=27,654)** | **Wide-QRS<br>cluster<br>(N=1,156)** | **P-Value** |
|---|---|---|---|---|---|---|
| **Demographic and clinical** |  |  |  |  |  |  |
| Male sex, no. [%] | 24853 [45.94%] | 8557 [45.39%] | 3028 [46.92%] | 12463 [45.09%] | 805 [69.7%] | **< 0.0001** |
| Age, yr | 65 [12] | 65 [11] | 65 [12] | 65.00 [11] | 70.00 [11] | **< 0.0001** |
| BMI, kg/m<sup>2</sup> | 25.80 [5.39] | 25.86 [5.29] | 26.28 [5.7] | 25.63 [5.38] | 26.6 [5.5] | **< 0.0001** |
| SBP, mmHg | 139 [25.5] | 139 [25.5] | 142 [26] | 138 [25] | 144.5 [24] | **< 0.0001** |
| DBP, mmHg | 79 [13.5] | 79.5 [13.5] | 80 [14] | 78 [13.5] | 79.5 [13] | **< 0.0001** |
| Height, cm | 170 [14] | 170 [14] | 170 [14] | 169 [15] | 173 [14] | **< 0.0001** |
| Diabetes, no. [%] | 2496 [4.61%] | 801 [4.25%] | 426 [6.6%] | 1165 [4.22%] | 104 [9%] | **< 0.0001** |
| Smoker, no. [%] | 1877 [3.47%] | 592 [3.14%] | 245 [3.8%] | 990 [3.58%] | 50 [4.33%] | 0.01 |
| Alcohol, no. [%] | 9091 [16.8%] | 3197 [16.96%] | 1074 [16.64%] | 4558 [16.49%] | 262 [22.68%] | **< 0.0001** |
| **Incidence of cardiovascular events** |  |  |  |  |  |  |
| AF | 822 [1.51%] | 278 [1.47%] | 139 [2.15%] | 378 [1.37%] | 27 [2.34%] | **< 0.0001** |
| HF | 295 [0.54%] | 90 [0.48%] | 83 [1.29%] | 115 [0.42%] | 7 [0.61%] | **< 0.0001** |
| Conduction disorders | 493 [0.91%] | 158 [0.84%] | 104 [1.61%] | 151 [0.55%] | 80 [6.92%] | **< 0.0001** |
| IHD | 1045 [1.93%] | 322 [1.71%] | 190 [2.94%] | 505 [1.83%] | 28 [2.42%] | **< 0.0001** |
| Cardiomypathy | 65 [0.12%] | 13 [0.07%] | 29 [0.45%] | 21 [0.08%] | 2 [0.17%] | **< 0.0001** |
| CVD | 2715 [5%] | 899 [4.76%] | 472 [7.31%] | 1222 [4.42%] | 122 [10.55%] | **< 0.0001** |

Number [%], median [interquartile range], bold indicates P < 0.001
BMI, body mass index. SBP, systolic blood pressure. DBP, diastolic blood pressure. AF, atrial fibrillation. HF, heart failure. IHD, ischemic heart disease. CVD, cardiovascular disease.

### 3.2 Derivation of ECG phenotypes

After feature selection, 277 standardised ECG indices were used as input to an unsupervised clustering model. The optimal number of clusters was determined using the elbow method, which identified four distinct ECG phenotypes (**Supplementary Figure 1B**). Visualization in a reduced three-dimensional space showed clear separation between clusters (**Supplementary Figure 1C**). Feature importance analysis indicated that morphological descriptors of the QRS complex based on Hermite functions contributed most strongly to phenotype discrimination (**Supplementary Table 3**).

To derive continuous measures of phenotype expression, an SVM-ECOC model was trained using the 48 most important ECG indices. The model showed strong performance in both training and test datasets, with sensitivity ranging 80.0%-95.1%, specificity from 93.2% to 99.8%, and F1-scores between 83.5 and 94.3% (**Supplementary Table 4**). These results support the use of SVM-ECOC membership scores as reliable quantitative representations of ECG phenotype expression.

The four discrete phenotype categories were descriptively named according to their key defining ECG characteristics: *Deep S-wave* (N=18,872), *Ventricular heterogeneity* (N=6,455), *Prominent T-wave* (N=27,654), and *Wide-QRS* clusters (N=1,156). Their electrophysiological characteristics are described in the following section.

Membership scores ranged from −2 to 0, with values closer to zero indicating stronger phenotype expression (**Figure 2A**). The degree of separation between members and non-members differed across phenotypes scores. Membership scores for the *Wide-QRS phenotype* showed the clearest separation, indicating a well-defined and homogeneous electrical pattern (**Figure 2B**). In contrast, *Deep S-wave* and *Prominent T-wave* phenotypes showed greater overlap with the rest of the population, suggesting higher within-phenotype heterogeneity.

**Figure 2.**
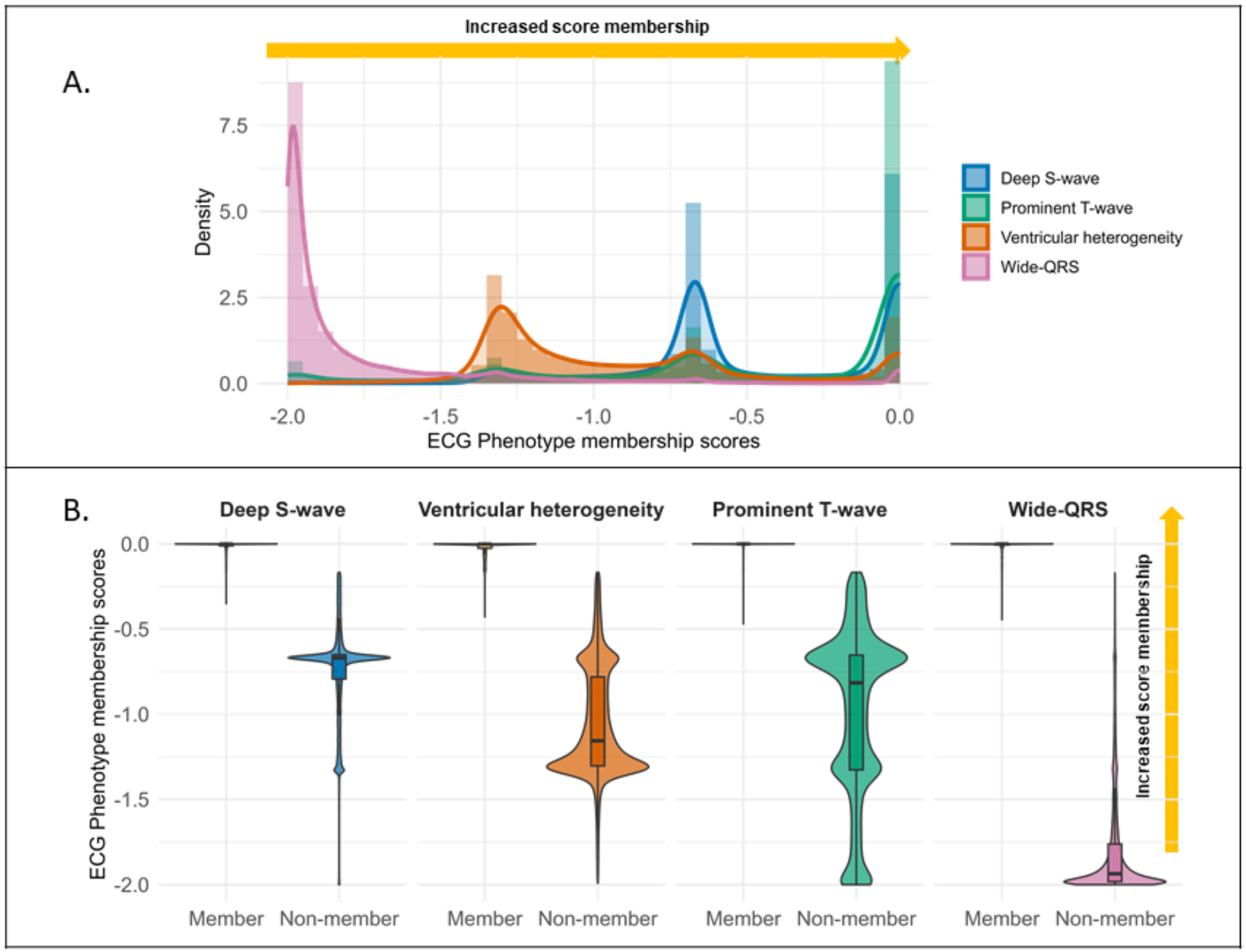
A. Density distribution of ECG phenotype membership scores for all observations. Scores closer to 0 correspond to observations consistent with the class, whereas strongly negative indicate rejection. Continuous lines represent smoothed density fits, and shaded areas indicate the score distributions for each cluster. B. Cluster discriminability was assessed between members and non-members. Wiide-QRS phenotype showed the highest discrimination.

Spearman correlation coefficients between phenotype membership scores showed moderate inverse correlations between *Deep S-wave* and *Prominent T-wave* (r= −0.5), *Ventricular heterogeneity* and *Prominent T-wave* (r= −0.4), and *Prominent T-wave* and *Wide-QRS* phenotypes (r= −0.3), with weaker correlations among the remaining phenotype pairs (**Table 2**).

**Table 2.** Genetic and phenotypic correlation between phenotypes.

|  |  | **Deep S-wave score** | **Ventricular heterogeneity score** | **Prominent T-wave score** | **Wide-QRS score** |
|---|---|---|---|---|---|
|  |  | **Genetic correlations** |  |  |  |
| **Deep S-wave<br>score** | **Phenotypic correlations** | 1 | -0.11 | **-0.72** | **0.52** |
| **Ventricular heterogeneity<br>score** |  | **-0.2** | 1 | **-0.55** | **-0.45** |
| **Prominent T-wave<br>score** |  | **-0.55** | **-0.47** | 1 | **-0.32** |
| **Wide-QRS<br>score** |  | **0.22** | **-0.13** | **-0.33** | 1 |
| **Heritability** |  | **13%** | **10%** | **17%** | **10%** |

Bold indicates P-Value < 0.01

### 3.3 Characterization of ECG features across ECG-based phenotypes

The four ECG-based phenotypes displayed distinct patterns in both ventricular depolarization and repolarization. The *Wide-QRS* phenotype was characterized by a right bundle branch block pattern (rsR’) in lead V1, broad slurred S-waves, leftward axis deviation, and prolonged QRS duration. In contrast, both *Deep S-wave* and *Prominent T-wave* phenotypes showed normal conduction intervals. However, the *Deep S-wave* phenotype was distinguished by a pronounced S wave in lead III and aVF. The *Ventricular heterogeneity* phenotype exhibited low T-wave amplitudes, marked T-wave morphological variability, and the shortest RR interval. This phenotype also showed higher second-order Hermite components in lead II, suggesting a predominance of bipolar T-wave morphologies. The *Prominent T-wave* phenotype generally had the largest QRS and T-wave amplitudes, although in leads I, aVR, aVL, V1, and V6, the *Wide-QRS* phenotype demonstrated the most prominent T-waves (**Figure 3A, Supplementary Table 5**).

**Figure 3.**
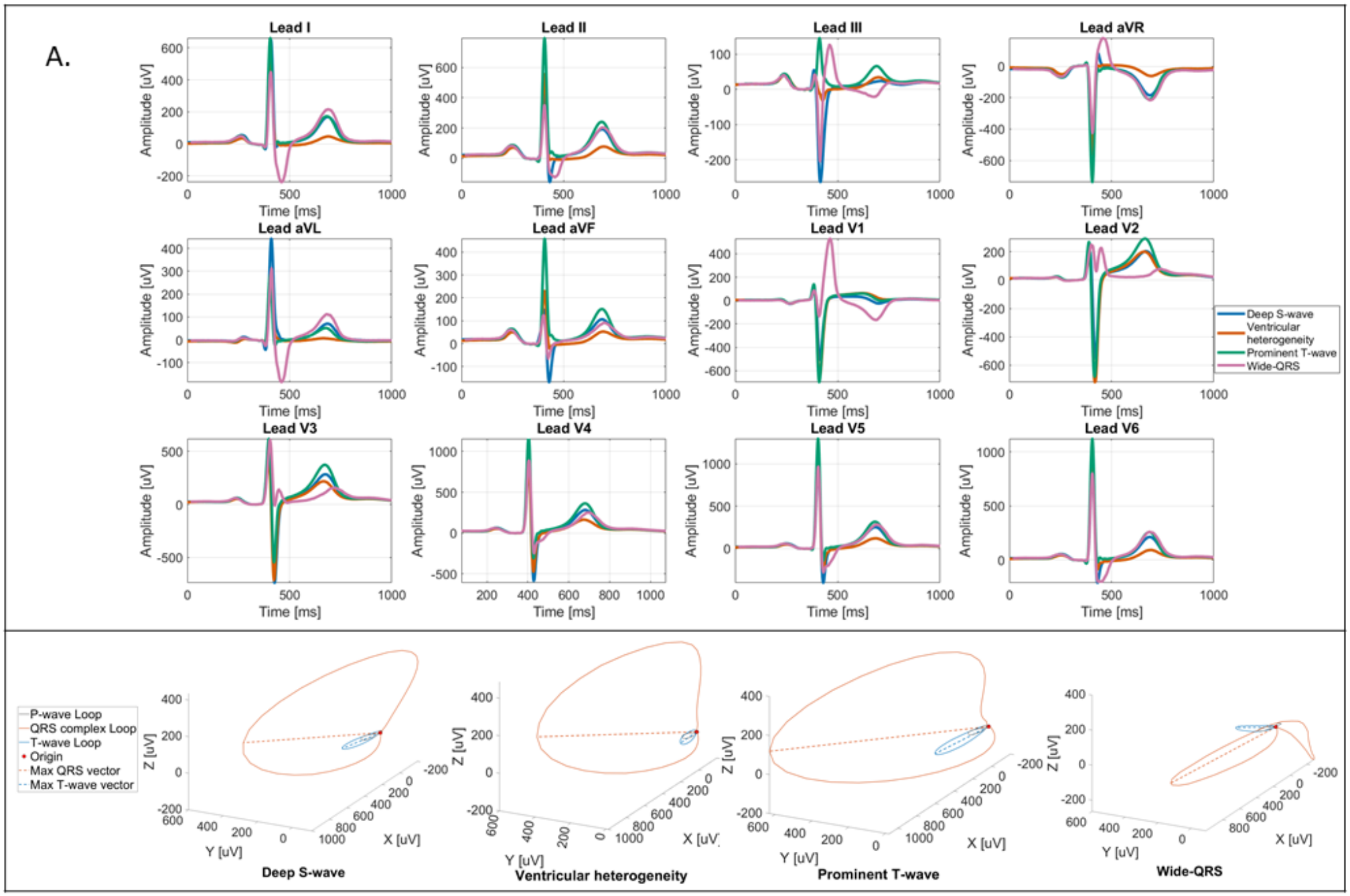
A. Representative median heartbeat ECG of each phenotype. B. Median vectorcardiographic plots represent spatial differences across phenotypes.

Spatial ECG indices further distinguished the phenotypes. The *Ventricular heterogeneity* phenotype showed the largest QRS-T angle (45.5 [60.5]), greatest QT dispersion (64 [58] ms), and the roundest P-wave loops (0.07 [0.09]) compared with the other phenotypes (**Supplementary Table 5**). Representative VCG plots for the median beat of each phenotype are shown in **Figure 3B**, illustrating these characteristic differences.

### 3.4 Clinical, anatomical, and functional characterization of ECG phenotypes

Differences in the distribution of demographic and clinical variables were observed between phenotypes categories. Compared with the other three phenotypes the *Wide-QRS* phenotype were older (70yr vs 65yr) and predominantly male (69.7% versus 45.8%). Both *Wide-QRS* and *Ventricular heterogeneity* phenotypes were more likely to have a diagnosis of diabetes, and higher BMI, blood pressure readings, and alcohol consumption (**Table 1**). CMR derived anatomical and functional measures were broadly similar across phenotypes, although *Wide-QRS* individuals had larger left and right ventricular volumes and greater LV mass compared with other phenotypes (**Supplementary Table 6**). While correlations between ECG phenotypes and demographic or CMR measures were statistically significant (P < 0.0001), the effect sizes were small, suggesting limited clinical relevance (**Supplementary Table 7**). Despite this, the *Wide-QRS* phenotype had a higher proportion of variance explained by anatomical or functional measures (3% versus 1%, **Supplementary Table 8**) than the other phenotypes.

### 3.5 Association with incident cardiovascular events

During a median follow-up of 4 years, a total of 822 AF, 295 HF, 493 conduction disease, 65 cardiomyopathy, 1045 IHD, and 2,715 composite CVD diagnoses were made. Event rates were higher in the *Wide-QRS* and *Ventricular heterogeneity* phenotypes across all outcomes (**Table 1**). In multivariable Cox proportional hazards models, higher continuous membership scores for the *Wide-QRS* phenotype were associated with an increased risk of conduction disease (HR [CI] per [1unit]: 3.1 [2.8-3.5]), cardiomyopathy (1.8 [1.2-2.8]), and HF (1.3 [1.1-1.7]). Higher continuous scores for the *Ventricular heterogeneity* phenotype conferred elevated risk across multiple endpoints, including cardiomyopathy (4.2 [2.6-6.9]), HF (2.2 [1.8-2.8]), conduction disease (1.5 [1.3-1.9]), IHD (1.5 [1.3-1.7]), AF (1.4 [1.2-1.6]), and composite CVD (1.4 [1.3-1.5]). In contrast, higher scores for the *Deep S-wave* and *Prominent T-wave* phenotypes were associated with lower cardiovascular risk, except for IHD, where only the scores for the *Deep S-wave* phenotype showed a significant association (**Figure 5, Supplementary Table 9**).

### 3.6 GWAS and heritability

The distribution of raw and transformed phenotype scores (the latter were used as input for the GWASs) are shown in **Supplementary Figure 2**. GWAS performed in 51,101 individuals of European ancestry identified 72 unique genome-wide significant loci (*P* < 5 × 10^−8^) across the four phenotypes, with additional independent signals bringing the total to 101 signals (96 unique). Conditional analyses, Manhattan plots, and QQ plots are listed in **Supplementary Table 10** and presented in **Figure 4A and Supplementary Figure 3**. Genomic inflation was minimal (λ = 1.01). Estimated heritability ranged from 10% for *Ventricular heterogeneity* and *Wide-QRS*, to 13% for *Deep S-wave,* and 17% for *Prominent T-wave* phenotypes (**Figure 4B)**. Genetic correlations largely mirrored phenotypic correlations: the strongest inverse correlation was observed between *Deep S-wave* and *Prominent T-wave* phenotypes (rg = −0.7, p < 0.001), whereas a modest correlation was observed between *Prominent T-wave* and *Wide-QRS* (rg = −0.3, p < 0.001). No significant correlation was observed between *Deep S-wave* and *Ventricular heterogeneity* phenotypes (**Table 2**, **Figure 4B)**.

**Figure 4.**
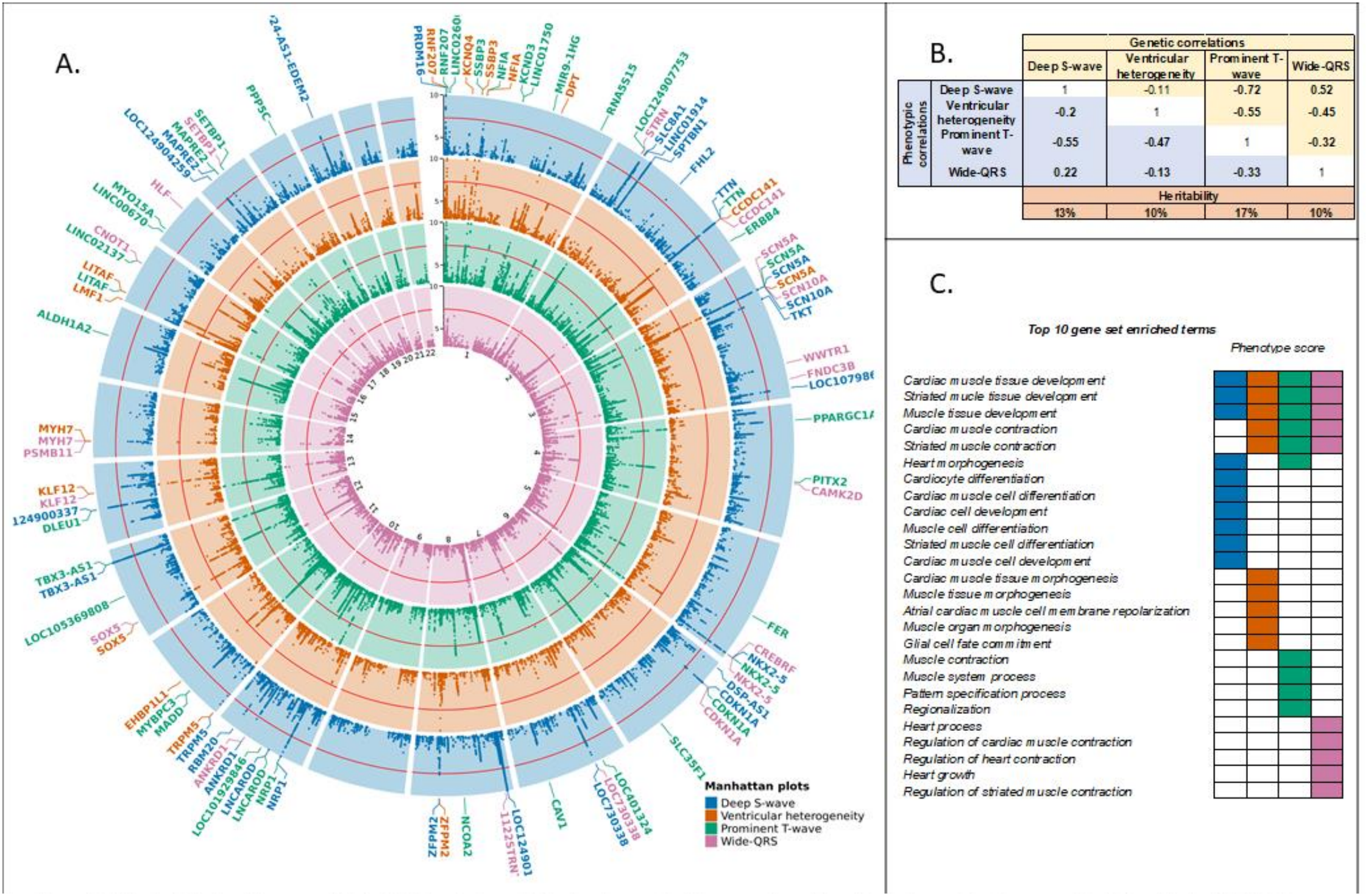
A. Circular Manhattan plots representing the GWAS results for each ECG phenotype membership score and annotation of nearest genes at each genome wide significant (P <5 × 10−8) loci. The Y-axis has been restricted to −log10 P-value < 12. B. Phenotypic (in blue) genotypic (yellow) correlation and heritability analyses of ECG phenotype membership scores. Bold indicates significant correlations. C. Top 10 enriched pathways for each phenotype.

Genetic correlations were compared with PR, QRS and QT intervals. Weak to moderate genetic correlations were observed with the strongest being with QRS duration (rg=0.37, 0.47 and −0.4 for *Deep S-wave, Wide-QRS* and *Prominent T-wave* phenotypes, respectively (**Supplementary Table 11**) indicating only partial overlap with the underlying genetic architecture of classical ECG measures. Across all lead and secondary independent signals (and proxies (R^2^>0.8) 67 (70%) have previously been reported for ECG traits, most commonly QT interval, QRS duration and PR interval (**Supplementary Table 12**). Of the remaining 27 signals, 11 (41%) have been reported for other phenotypes including cardiovascular diseases (such as cardiomyopathy, coronary artery disease, AF, **Supplementary Table 13**).

### 3.7 Candidate gene prioritization and functional enrichment

Annotation of lead, secondary signals and their proxies identified seven missense variants, including two that are predicted to be deleterious located in TTN and CCDC141 genes, with functional relevance to cardiac contraction, cardiac electrical activity, development, metabolism, and cardiomyocyte adaptation to mechanical stress^37,38^. eQTL and Hi-C analyses prioritized tissue-specific target genes (**Supplementary Tables 14 and 15**), and PoPS analysis highlighted 29 candidate genes for *Deep S-wave*, 18 for *Ventricular heterogeneity*, 45 for *Prominent T-wave*, and 20 for *Wide-QRS* (**Supplementary Table 16**). Functional enrichment analyses indicated shared processes such as muscle development and contraction, while phenotype-specific enrichments among the top 10 terms reflected striated and cardiac muscle cell differentiation and development (*Deep S-wave*), muscle tissue morphogenesis and atrial repolarization (*Ventricular heterogeneity*), muscle system processes (*Prominent T-wave*), and cardiac muscle contraction (*Wide-QRS*, **Figure 4C**, **Supplementary Table 17)**. Unique phenotype enrichment processes are shown in **Supplementary Figure 4.** KEGG pathway analysis further revealed phenotype-specific pathways, such as adrenergic signalling in cardiomyocytes for *Ventricular heterogeneity* and *Wide-QRS* (rich factor 0.02 vs 0.02), dilated cardiomyopathy for *Prominent T-wave* (rich factor: 0.04), and cytoskeleton organisation for *Deep S-wave* (rich factor: 0.01).

### 3.8 Polygenic risk scores and PheWAS

Phenotype-specific PRS demonstrated associations with incident cardiovascular disease. These results supported the associations found for the membership scores, but with some effects observed in opposite direction. *Wide-QRS* PRS was associated with a lower risk of AF (0.96 [0.95-0.97]) and HF (0.97 [0.95-0.99]). *Ventricular heterogeneity* PRS was associated with a lower risk of conduction disorders (0.97 [0.96-0.99]), whereas *Prominent T-wave* PRS was associated with a higher risk of AF (1.05 [1.03-1.06]). *Deep S-wave* PRS was associated with an increased risk of conduction disorders (1.04 [1.01-1.06], **Supplementary Table 18, Figure 5B**). PRSs explained a modest proportion of variance in ECG phenotype scores (2-3%, **Supplementary Table 19**). PheWAS revealed significant associations for *Prominent T-wave* PRS (AF and flutter, *P* < 1.67 × 10⁻⁴, Bonferroni corrected), and *Wide-QRS* PRS (bundle branch block and conduction disorders), with no significant associations for *Deep S-wave* or *Ventricular heterogeneity* PRS **(Supplementary Table 20)**.

**Figure 5.**
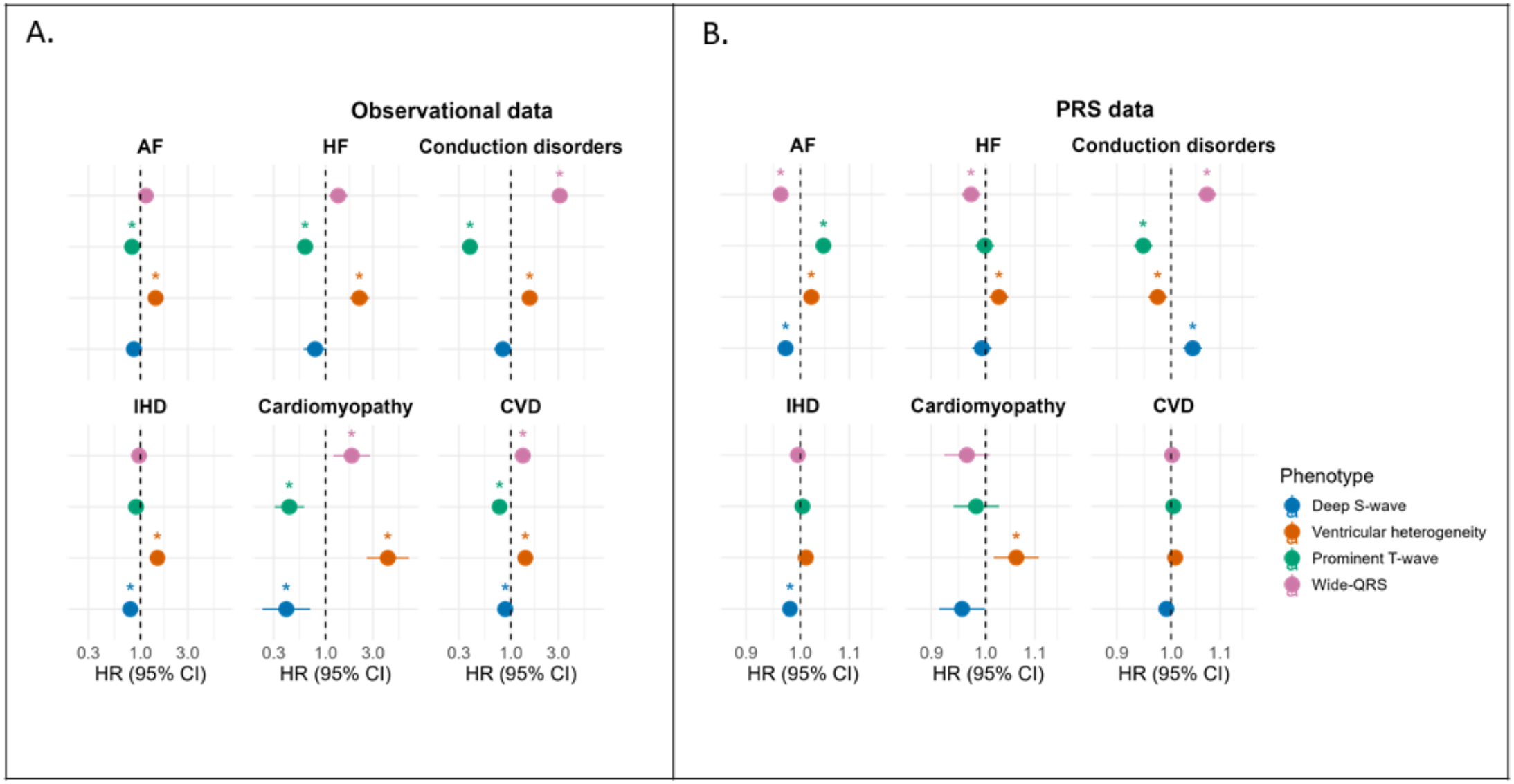
Forest plots represent the results of the multivariable cox models for risk of incident AF, HF, conduction disorders, IHD, cardiomyopathy, and CVD. A. Shows the association with the ECG phenotype membership score. B. Shows the association with the standardized PRS of the ECG phenotypes. AF, atrial fibrillation. HF, heart failure. IHD, ischemic heart disease. CVD, cardiovascular disease. HR, hazard ratio. CI, confidence interval. HR and CI are shown in the logarithmic scale. Star (‘*’) indicates Bonferroni adjusted significance.

## 4. Discussion

In this study, we identified four distinct latent ECG-derived phenotypes in a CVD-free population, demonstrating that standard 10-second, 12-lead resting ECGs contain structured electrical signatures not captured by conventional ECG indices when analysed individually. These phenotypes represent reproducible, physiologically meaningful patterns of cardiac electrical activity, characterized as Deep S-waves, Ventricular heterogeneity, Prominent T-wave and Wide-QRS. Furthermore, these phenotypes showed differential cardiovascular risk profiles and genetic associations supporting biological relevance.

The demographic profile of individuals in the *Wide-QRS* group was distinct from the other phenotypes, characterized by a substantially great proportion of men, older age, higher alcohol consumption and a greater prevalence of diabetes. This pattern is consistent with prior studies linking QRS prolongation to ageing, cardiometabolic burden, and adverse lifestyle factors^42^. A higher continuous score for this phenotype was associated with an increased risk of conduction disorders, cardiomyopathy, and HF. Consistently, prioritised candidate genes from GWAS were *SCN5A*, *NKX2-5*, *TTN* and *MYH6* which have established associations with these clinical conditions ^43,44^.

The *Ventricular heterogeneity* phenotype, exhibited a demographic profile comparable to the *Deep S-wave* and *Prominent T-wave* phenotypes, with no meaningful differences in baseline characteristics; yet higher *Ventricular heterogeneity* membership scores were associated with a higher risk of all tested cardiovascular diseases, particularly conduction disease, cardiomyopathy and heart failure. Interestingly, this phenotype was characterised by marked T-wave morphological variability, low T-wave amplitudes, a predominance of bifid T-waves in lead II and greater QT dispersion, which are commonly observed in channelopathies including Long QT Syndrome^26^. This is also reflected in the prioritised candidate genes, which included *KCNQ1*, *SCN5A*, *KLF12, LITAF* and *NFIA,* that have recognised associations with congenital Long QT syndrome and QT interval GWAS^26^, In addition, this phenotype displayed patterns resembling ventricular depolarisation and repolarisation abnormalities, which have been associated with cardiomyopathy^8^ and heart failure^45^.

Importantly, despite a similar demographic and clinical profile comparable to the two lower-risk groups, we identified a group of individuals with ECG features that are difficult to quantify manually and are distinct from classical ECG variables, that are strongly associated with cardiovascular risk. This underscores the strength of our approach and suggests that quantitative scoring of these high-risk phenotypes could be used as a tool for population-level screening. By capturing a continuous spectrum of risk rather than rigid categories, it enables early stratification and helps identify asymptomatic individuals who would benefit most from targeted secondary investigations (e.g., echocardiogram) and/or monitoring. In terms of practical translation, this framework could be seamlessly integrated into electronic health records as an automated backend tool to screen routine primary care ECGs. This approach offers substantial added value over traditional stratification by detecting subclinical myocardial alterations before they become clinically overt, and by refining risk independently of classical metabolic risk scores (e.g., SCORE2) through detecting an individual’s baseline electrophysiological substrate. At the same time, further studies should evaluate whether ECG-derived phenotype scores add clinically useful information to established risk stratification approaches. Given that we were unable to test association with malignant ventricular arrhythmia due to the small number of incident events for this outcome in the general population, it would be of interest to perform this analysis in high-risk cohorts.

Higher *Deep S-wave* and *Prominent T-wave* phenotypes scores were associated with lower cardiovascular risk. While both exhibited subtle differences in ventricular depolarization and repolarization morphologies, higher *Deep S-wave* phenotype scores conferred a specific lower risk for IHD, whereas the *Prominent T-wave* phenotype displayed broader protection across multiple cardiovascular outcomes. Both phenotypes were associated with normal cardiac anatomy and function, within healthy reference ranges ^46^, and exhibited strong inverse genetic and phenotypic correlations. Polygenic risk score analyses broadly supported these low-risk profiles, although associations with AF and conduction disorders were less consistent. This discrepancy likely reflects the complementary nature of the measurements: ECG-derived phenotype scores capture current electrophysiological vulnerability, whereas PRS reflect lifelong inherited predisposition assessed in an external population. Overall, ECG phenotypes were largely independent of cardiac anatomy. Even in the *Wide-QRS* phenotype, where individuals had higher ventricular volumes and mass, structural parameters explained only a modest proportion of phenotype expression, suggesting that these phenotypes reflect electrical properties that are only partially captured by conventional measures of cardiac structure. These findings support further evaluation of ECG-based phenotyping in cardiovascular risk stratification studies.

Genetic analyses supported the biological relevance of these phenotypes. Heritability estimates ranged from 10% to 17%, slightly lower but comparable to established ECG traits such as QT interval (29%), QRS duration (30%)^26^ and Tpe interval (16%)^47^. Higher CVD risk phenotypes (*Wide-QRS* and *Ventricular heterogeneity*) had lower heritability estimates compared with lower-risk phenotypes, suggesting a greater contribution of non-genetic factors. These non-genetic factors could be mediated by non-cardiovascular comorbidities or environmental factors such as smoking or alcohol consumption.

Candidate gene prioritization and functional enrichment analyses further supported phenotype-specific biology, bridging unique genetic architectures directly to clinical disease risk. The *Deep S-wave* phenotype was enriched for pathways related to cardiac muscle cell differentiation, suggesting a stable developmental electrical substrate^48^, while the *Prominent T-wave* phenotype highlighted coordinated muscle system processes, consistent with uniform electromechanical function^49^. In contrast, the high-risk phenotypes captured integrated genetic vulnerabilities that drive clinical disease progression. The *Ventricular heterogeneity* phenotype highlighted pathways involved in cardiac muscle morphogenesis and atrial repolarization, aligning with its reduced electrical stability^48^, whereas the *Wide-QRS* phenotype was enriched for regulation of cardiac muscle contraction and heart growth, consistent with adverse remodelling and progressive mechanical inefficiency^50^.

Previous ECG phenotyping studies have been limited either by small sample sizes, heterogeneous cohorts including individuals with established CVD^2,6,8^, or are focused on mental state associations in healthy populations^6^. To our knowledge, this is the first large-scale unsupervised ECG phenotyping study in a CVD-free population that integrates detailed morphological ECG indices with longitudinal cardiovascular risk stratification and genetic validation, providing evidence for the biological and clinical relevance of the identified phenotypes. Methodologically, our approach using continuous membership scores preserved information on the distance to each ECG cluster and avoided relying only on mutually exclusive cluster assignment in association analyses. This approach also increased statistical power for genetic analyses in the context of imbalanced cluster sizes, is a novel framework that can be replicated for other cardiac and non-cardiac phenotypes including CMR-derived measurements.

Study limitations include the predominantly European ancestry population of the UK Biobank study, which may limit generalizability to other populations. Second, associations between ECG phenotypes and outcomes were assessed within the same cohort used to derive the phenotypes; although the SVM-ECOC membership model included an internal train-test split, external validation in independent cohorts is required. However, results from genetically predicted phenotypes in individuals not included in the original clustering were predominantly concordant. Third, GWAS analyses were restricted to individuals of European ancestry, and the transferability of the genetic findings to other ancestries remains uncertain. Fourth, genetic, pathway, and candidate-gene analyses support biological relevance but do not establish causal mechanisms. Future studies in independent and more ancestrally diverse cohorts will be essential to confirm the generalizability and clinical utility of these ECG-derived phenotypes.

## 5. Conclusions

In a population-based cohort of UK Biobank participants without prevalent CVD, unsupervised machine-learning analysis of advanced 12-lead ECG features identified four ECG-derived electrical phenotypes: Deep S-wave, Ventricular heterogeneity, Prominent T-wave, and Wide-QRS. These phenotypes showed distinct clinical associations. Ventricular heterogeneity was associated with higher risk across multiple incident cardiovascular endpoints, particularly cardiomyopathy and heart failure, whereas Wide-QRS was associated with conduction disease, cardiomyopathy, heart failure, and the strongest CMR-derived structural and functional differences. Deep S-wave and Prominent T-wave phenotypes were associated with lower-risk profiles, with Deep S-wave showing a specific association with lower ischemic heart disease risk. Genetic analyses showed modest heritability and phenotype-specific loci, supporting biological relevance and suggesting distinct genetic architecture. However, the observational design and absence of external validation preclude causal or mechanistic interpretation. Further studies are required to validate these ECG phenotypes in independent and more diverse cohorts and to determine their incremental value for clinical risk stratification.

## 6. Acknowledgments and Funding

This research utilised Queen Mary’s Apocrita HPC facility, supported by QMUL Research-IT, http://doi.org/10.5281/zenodo.438045. This work was supported by projects PID2021-128972OA-I00, PID2023-148975OB-I00, CNS2023-143599, CNS2022-135899, TED2021-130459B-I00, RYC2019-027420-I and RYC2021-031413-I, funded by the Spanish Ministry of Science and Innovation (MCIN/AEI/10.13039/501100011033). PBM, WJY and SEP acknowledge the support of the National Institute for Health and Care Research Barts Biomedical Research Centre (NIHR-203330); a delivery partnership of Barts Health NHS Trust, QMUL, St George’s University Hospitals NHS Foundation Trust and St George’s University of London. MMS and WJY recognize the NIHR Integrated Academic Training programme, which supports their Academic Clinical Lectureship posts. This study was conducted using the UK-Biobank [access application-2964], data provided by patients and collected by the NHS as part of their care and support.

Barts Charity (G-002346) contributed to fees required to access UK-Biobank data [access application-2964]. SEP acknowledges the British Heart Foundation (BHF) for funding the manual analysis to create a CMR imaging reference standard for the UK-Biobank imaging resource in 5000 CMR scans (www.bhf.org.uk; PG/14/89/31194). This work was supported by the BHF: FS/CRTF/22/24353.

UK Biobank data are available to approved researchers through the UK Biobank access procedure. Derived ECG phenotype scores and analysis code may be made available upon reasonable request subject to UK Biobank data-access restrictions and institutional approvals.

## Non-standard Abbreviations and Acronyms

AF: atrial fibrillation
BMI: body mass index
CI: confidence interval
ECOC: error-correcting output codes
eQTL: expressed quantitative trait locus
GO: gene ontology
GSEA: gene set enrichment analysis
GWAS: genome wide association studies
HF: heart failure
Hi-C: long-range chromatin interaction
HR: hazard ratio
ICD: international classification of disease
IHD: ischemic heart disease
KEGG: Kyoto encyclopedia of genes and genomes
KNN: k-nearest neighbours
LD: linkage disequilibrium
LV: left ventricle
pheWAS: phenome wide association studies
PoPS: polygenic priority scores
PRS: polygenic risk scores
QQ: quantile-quantile
SNV: single nucleotide variant
SVM: support vector machines
VCG: vectorcardiogram
VEP: variant effect predictor

