## Supplementary material for "Unsupervised ECG-derived electrical phenotypes reveal distinct physiological states, genetic profiles and cardiovascular risk trajectories": Suplemental Materials

#### Unsupervised clustering of latent ECG phenotypes and calculation of membership scores

ECG indices with high Spearman’s correlation ($r^2>0.8$) with any other ECG index or missing data >10% were excluded. Missing values in the remaining indices were imputed using k-nearest neighbours (KNN, ‘VIM’ R package [17] with the five most similar observations. Each ECG index was adjusted for age, sex and body mass index (BMI) in multivariable linear regression models and their standardized residuals (z-scores) were used in all subsequent analyses.

The optimal number of ECG phenotype-based clusters (k) was determined using a grid search (k=2-10) and the elbow method[18], selecting the solution with the lowest within-cluster sum of squared distances. An unsupervised ‘k-means’ clustering algorithm was applied to derive the centroids of the ‘k’ distinct clusters using the squared-Euclidean distance. To enhance robustness and mitigate the impact of poor initialization, clustering was performed with 10 random replicates for each value of ‘*k’*, with the solution minimising the within-cluster sum of squares retained. Unsupervised clustering analyses were performed in MATLAB R2022b.

To derive quantitative measures of phenotype membership, a multiclass Error-Correcting Output Codes framework with support vector machines (SVM-ECOC)[19] model with a linear kernel was trained on 80% of the dataset and tested on the remaining 20%. The model used a minimal subset of ECG indices selected to achieve at least an 80% sensitivity and specificity, based on prior random forest feature importance analysis (using 500 trees and the ‘randomForest’ R package [20], **Supplementary Table 3**). The performance of the SVM-ECOC model was assessed by reporting sensitivity, specificity and F1-score. Each observation was assigned a membership score, reflecting the confidence of assignment to each latent ECG phenotype (ranging from -2 to 0), with higher values (closer to 0) indicating stronger association[19]. Cluster discriminability was assessed by comparing membership score distributions across the ECG phenotypes.

#### Genetic architecture of ECG phenotypes

To unravel the genetic architecture underlying the ECG phenotypes, we performed genome-wide association studies (GWAS), including only White-European ancestry and excluded participants with discordant genetic sex compared to self-reported sex. After excluding individuals with missing genetic information, a total of 51,101 individuals remained for GWAS studies. Given that the ECG phenotypes did not follow a normal distribution, we applied the rank-based inverse normal transformation to each ECG phenotype (on the standard deviation scale).

GWAS analyses were performed using the REGENIE software (version 3.3.gz) [21] and imputed genotype data from the Trans-Omics for Precision Medicine (TOPmed) reference panel[22]. Quality control of genotyped data was performed using PLINK v1.9[29], single nucleotide variants (SNVs) with missingness >1.5% or significant deviation from Hardy-Weinberg equilibrium ($< 1\times10^{-6}$) were excluded. Additionally, we filtered to include only common SNVs with minor allele frequency (MAF) >0.01 and good imputation quality (determined by $R^2 > 0.3$). Assuming an additive genetic model, REGENIE fits a whole-genome regression framework for quantitative phenotypes based on mixed linear models adjusted for age, sex, BMI, height, genetic array (UK Biobank/UK BiLEVE) and the top 10 principal components of genetic ancestry to identify genetic variants significantly associated with the phenotypes.

Heritability and genetic correlation between the ECG phenotypes and standard ECG intervals was assessed using linkage disequilibrium (LD) score regression software[24]. In order to perform LD score regression, we employed the database ‘dbSNP’ v152 [25] to convert the reference genome in build GRCh38 chromosome and position to rsID. The LD score regression intercept was used to determine the genomic inflation confusion. Quantile-quantile (QQ) plots and circular manhattan plots were generated from the GWAS summary statistics using the ‘qqman’, ‘circlize’ and ‘ComplexHeatmap’[28] R packages. Genetic loci were defined as regions within ±500 kilobases (kb) around lead SNVs (those above the GWAS threshold $P<5x10^{-8}$). To refine locus boundaries, we considered variants in LD with the lead SNV ($r^2 > 0.1$), extending the region by an additional 50 kb beyond the most distal variants in LD. If the LD-defined boundaries exceeded the default ±500 kb window, the broader LD-based boundaries were used. Overlapping loci were merged into a single genomic region.

Conditional analyses to identify secondary independent signals within each genome-wide significant loci were performed using GCTA, version 1.94.1[30]. To be considered as a secondary signal the SNV should met several criteria. First, the SNV had nominal significance ($1x10^{-6}$). Second, the difference in statistical strength between the lead SNV and the secondary SNV was relatively small (the ratio of their association signals on the $–log_{10}(P)$ scale), less than 1.5. Finally, the ratio of the unconditioned and conditioned P-values for the secondary SNV also had to be less than 1.5 on the $–log_{10}$ scale, to confirm that the secondary signal remained relatively stable after conditioning on the lead SNV as in [29].

Multiple bioinformatics analyses followed on the GWAS results. First, the effects on human biology of the lead variants and secondary signals were annotated using the ‘Ensembl Variant Effect Predictor software’ [32] (VEP), version 105.0. Second, we generated a list of nearest genes to each locus (within ±50kb and at $r^2 > 0.8$ of the lead SNV and secondary signals) using the ‘Biocmanager’ R package, version 3.20 [31].

Third, to prioritize candidate genes, we implemented polygenic priority scores (PoPS)[33]. PoPS integrates trait-relevant gene features to prioritize genes within GWAS regions by leveraging global functional patterns across polygenic associations. Higher PoPS’ scores indicate that a given gene is more consistent with the functional profile expected for the ECG phenotype, thus providing stronger support for its potential causal role.

Studies have shown that the combination of PoPS with locus-based gene prioritization methods offers increased confidence in identifying candidate genes[33]. Therefore, we implemented colocalization with expressed quantitative trait locus (eQTL, [34]) to further refine the identification of causal genes. This approach assesses if a SNV is linked to both gene expression and a complex trait, indicating a shared causal signal[34]. We focused on tissue-specific gene expression in the left ventricle (LV), aortic artery, coronary artery and atrial appendage tissues. Lead variants and their proxies ($r^2 > 0.8$) were tested for overlap with lead eQTLs in each tissue using the Genotype-Tissue Expression (GTEx, version 10) database[35]. Then the Bayesian models estimates the posterior probability that two traits share the same causal variant (PP4) or, alternatively, that they are driven by distinct causal variants (PP3). Colocalization was conducted using the ‘coloc’ R package [34], and a PP4 of >75% was considered evidence of a shared causal variant between gene expression and the GWAS trait in a given tissue as in [29]. Analyses were repeated under different prior probabilities of colocalization (1e-5, 2e-6 and 1e-6), allowing the robustness of the evidence to be assessed under varying statistical assumptions.

To further refine the identification of causal genes, we included long-range chromatin interaction (Hi-C) using data from aorta, right atrium, left and right ventricles[36]. This method takes into account the three-dimensional structure of the genome, enabling the detection of physical chromatin interactions within variants and distal genes that may influence gene regulation. Candidate genes were prioritized integrating results from multiple complementary sources of evidence: genomic proximity to the lead variant, presence of missense variants, PoPS genes, eQTL associations, Hi-C interactions and established biological relevance to cardiac function and disease mechanisms [37,38].

Fourth, gene set enrichment analyses (GSEA) were conducted using the candidate genes as input and implemented with the R package ‘ClusterProfiler’[39] (version 4.14.6) for the Kyoto encyclopedia of genes and genomes (KEGG) pathways and gene ontology (GO) biological processes to determine which biological processes are highlighted by the highest-scoring genes. Statistical significance was assessed using a permutation-based approach, with nominal p-values adjusted for multiple testing using the Benjamini–Hochberg false discovery rate method. Enriched GO terms and pathways with an adjusted $P < 0.05$ were considered statistically significant.

### Supplementary Figures

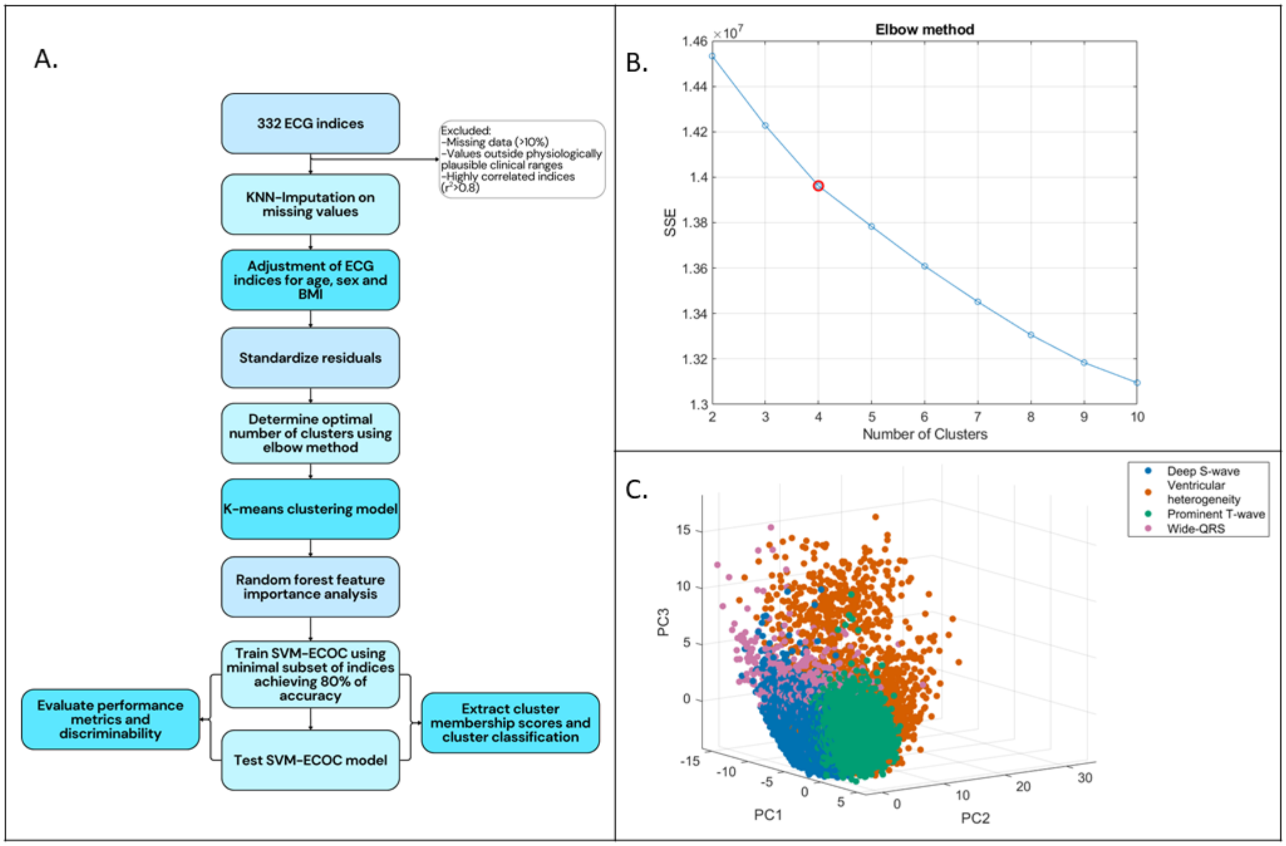

**Supplementary Figure 1. A**. Optimal k determined by the elbow method, as the point where further increases in k yield diminishing reductions in SSE. SSE, within-cluster sum of squared distances. **B.** Three-dimensional representation of the identified clusters in the CVD-free IMG-UKB cohort by its three main principal components. Each point represents an allocated individual. Clusters are defined by colors blue (Deep S-wave), orange (Ventricular heterogeneity 2), green (Prominent T-wave) and pink (Wide QRS). PC, principal component.

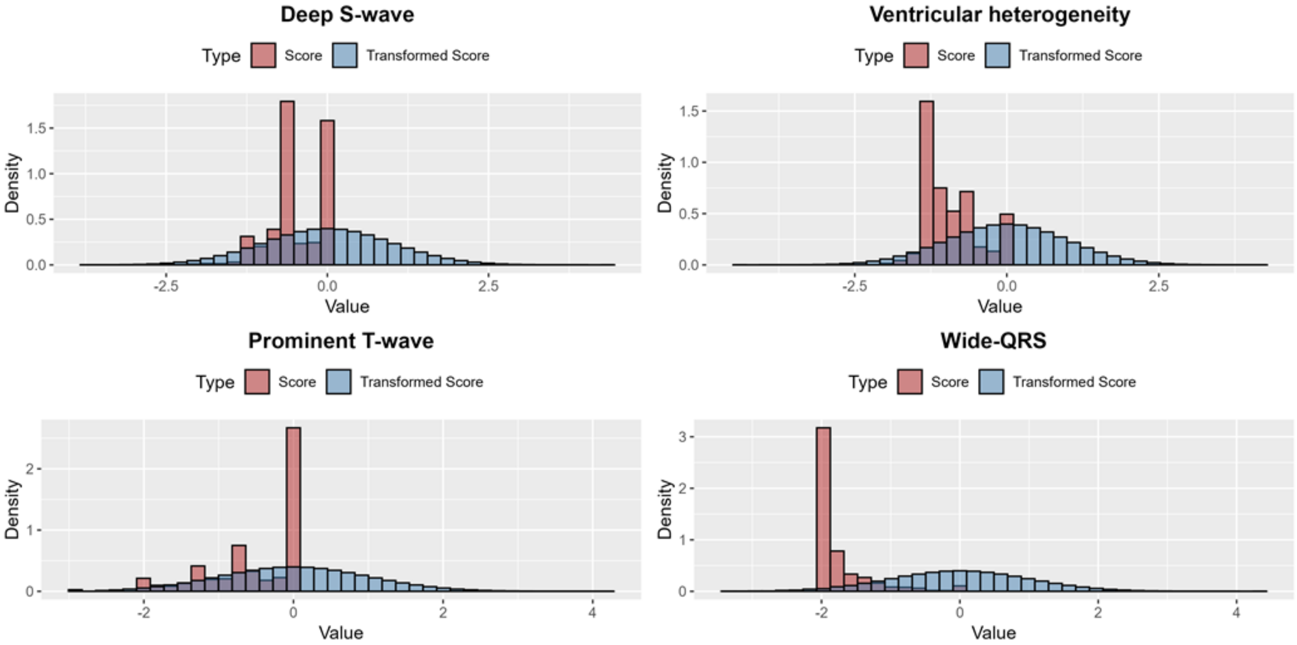

**Supplementary Figure 2.** Distribution of original ECG phenotype membership scores (in red) and transformed scores (in blue) for GWAS studies. Given that the ECG phenotype scores did not follow a normal distribution, we applied the rank-based inverse normal transformation to each ECG phenotype score.

1

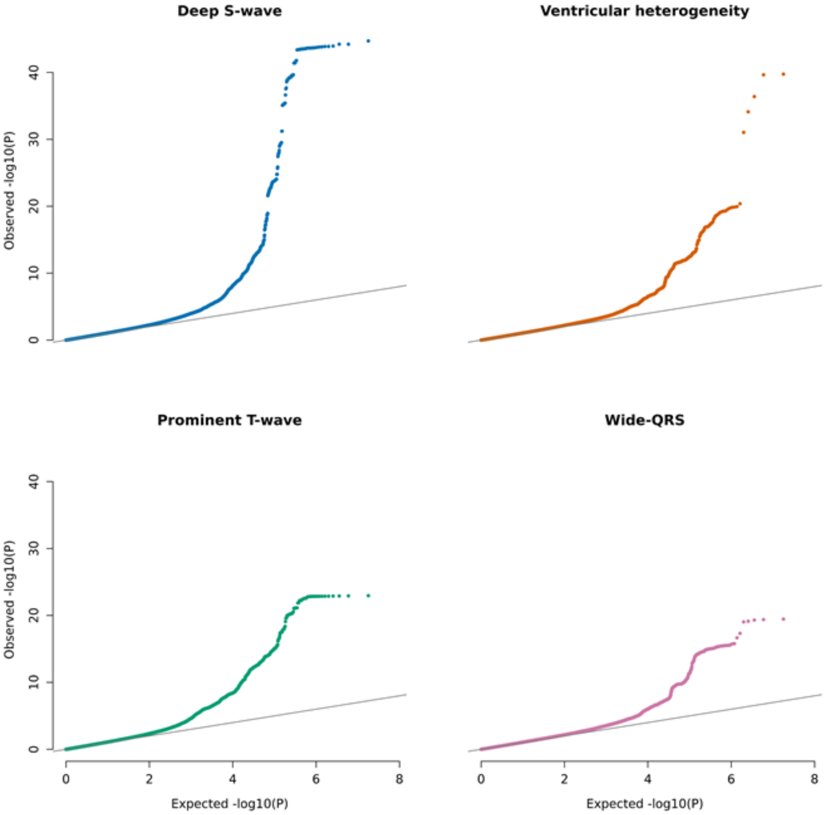

**Supplementary Figure 3.** QQ plots demonstrated no evidence of confounding for population structure in the GWAS studies.

1

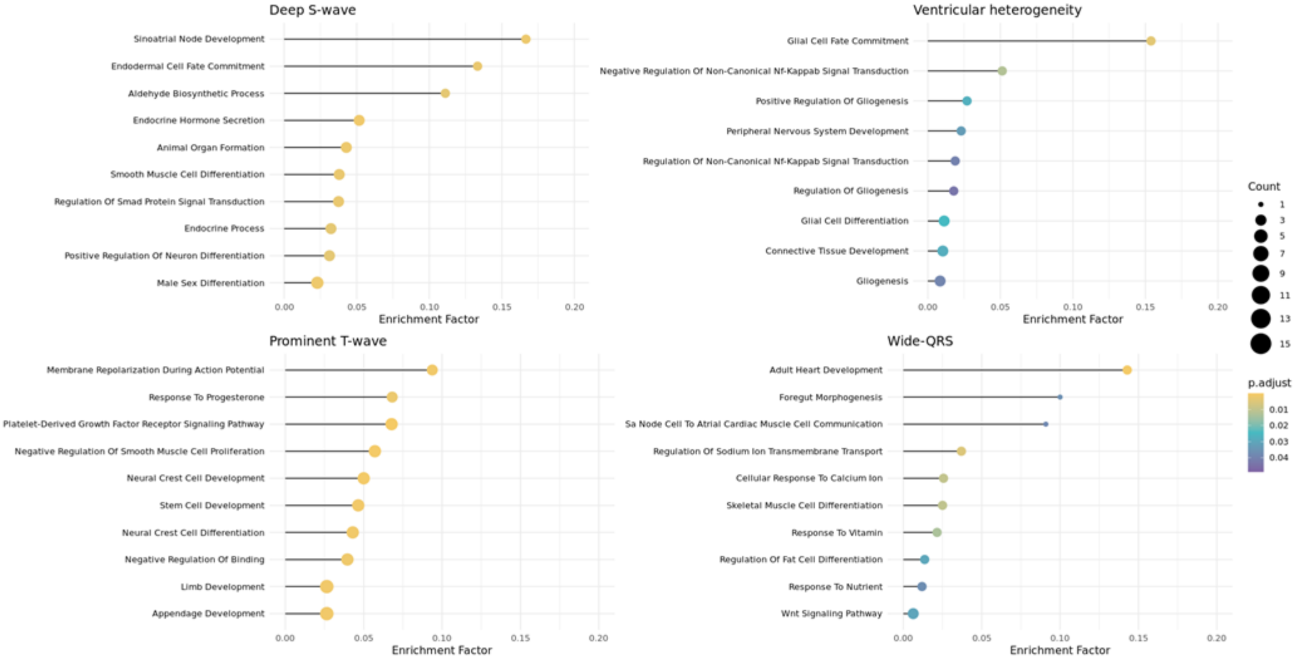

**Supplementary Figure 4.** Dotplots of the top 10 most enriched and significant phenotype-specific biological processes for each ECG cluster score. Enriched GO terms and pathways with an adjusted p-value $< 0.05$ were considered statistically significant.

**Supplementary Table 1: ICD and OPCS4 codes used to define cardiovascular diseases**

| Disease | ICD9 codes | ICD10 codes | OPCS4 codes | Definition |
| --- | --- | --- | --- | --- |
| Cardiovascular Diseases | 411.1 | I20 | | Unstable angina |
| | | I20.0 | | Unstable angina |
| | | I20.9 | | Angina pectoris, unspecified |
| | | I21 | | Acute myocardial infarction |
| | 410.11 | I21.0 | | Acute transmural myocardial infarction of anterior wall |
| | 410.41 | I21.1 | | Acute transmural myocardial infarction of inferior wall |
| | 410.81 | I21.2 | | Acute transmural myocardial infarction of other sites |
| | 410.91 | I21.3 | | Acute transmural myocardial infarction of unspecified site |
| | 410.71 | I21.4 | | Acute subendocardial myocardial infarction |
| | | I21.9 | | Acute myocardial infarction, unspecified |
| | | I22 | | Subsequent myocardial infarction |
| | 410.01/410.11 | I22.0 | | Subsequent myocardial infarction of anterior wall |
| | 410.21/410.31/410.41 | I22.1 | | Subsequent myocardial infarction of inferior wall |
| | 410.51/410.61/410.81 | I22.8 | | Subsequent myocardial infarction of other sites |
| | | I22.9 | | Subsequent myocardial infarction of unspecified site |
| | | I24 | | Other acute ischaemic heart diseases |
| | | I24.0 | | Coronary thrombosis not resulting in myocardial infarction |
| | 411.89 | I24.8 | | Other forms of acute ischaemic heart disease |
| | | I24.9 | | Acute ischaemic heart disease, unspecified |
| | | I25 | | Chronic ischaemic heart disease |
| | 429.2 | I25.0 | | Atherosclerotic cardiovascular disease, so described |
| | 414.0 | I25.1 | | Atherosclerotic heart disease |
| | | I25.2 | | Old myocardial infarction |
| | 414.10/414.19 | I25.3 | | Aneurysm of heart |
| | | I25.4 | | Coronary artery aneurysm |
| | 414.8 | I25.5 | | Ischaemic cardiomyopathy |
| | | I25.6 | | Silent myocardial ischaemia |
| | | I25.8 | | Other forms of chronic ischaemic heart disease |
| | 414.8/414.9 | I25.9 | | Chronic ischaemic heart disease, unspecified |
| | | I23 | | Certain current complications following acute myocardial infarction |

| | | | | |
| --- | --- | --- | --- | --- |
| | | I23.0 | | Haemopericardium as current complication following acute myocardial infarction |
| | | I23.1 | | Atrial septal defect as current complication following acute myocardial infarction |
| | | I23.2 | | Ventricular septal defect as current complication following acute myocardial infarction |
| | | I23.3 | | Rupture of cardiac wall without haemopericardium as current complication following acute myocardial infarction |
| | | I23.4 | | Rupture of chordae tendineae as current complication following acute myocardial infarction |
| | | I23.5 | | Rupture of papillary muscle as current complication following acute myocardial infarction |
| | | I23.6 | | Thrombosis of atrium , auricular appendage and ventricle as current complications following acute myocardial infarction |
| | | I23.8 | | Other current complications following acute myocardial infarction |
| | | | 1070 | Coronary angioplasty (ptca) + stent |
| | | | 1095 | Coronary artery bypass grafts (cabg) |
| | | | 1523 | Triple Heart bypass |
| | | | K40 | Saphenous vein graft replacement of coronary artery |
| | | | K40.1 | Saphenous vein graft replacement of one coronary artery |
| | | | K40.2 | Saphenous vein graft replacement of two coronary arteries |
| | | | K40.3 | Saphenous vein graft replacement of three coronary arteries |
| | | | K40.4 | Saphenous vein graft replacement of four or more coronary arteries |
| | | | K40.9 | Unspecified saphenous vein graft replacement of coronary artery |
| | | | K41 | Other autograft replacement of coronary artery |
| | | | K41.1 | Autograft replacement of one coronary artery NEC |
| | | | K41.2 | Autograft replacement of two coronary arteries NEC |
| | | | K41.3 | Autograft replacement of three coronary arteries NEC |
| | | | K41.4 | Autograft replacement of four or more coronary arteries NEC |
| | | | K42 | Allograft replacement of coronary artery |
| | | | K42.4 | Allograft replacement of four or more coronary arteries |
| | | | K44 | Other replacement of coronary artery |
| | | | K44.1 | Replacement of coronary arteries using multiple methods |
| | | | K44.2 | Revision of replacement of coronary artery |

| | | | | |
|---|---|---|---|---|
| | | | K44.9 | Unspecified other replacement of coronary artery |
| | | | K45 | Connection of thoracic artery to coronary artery |
| | | | K45.1 | Double anastomosis of mammary arteries to coronary arteries |
| | | | K45.2 | Double anastomosis of thoracic arteries to coronary arteries NEC |
| | | | K45.3 | Anastomosis of mammary artery to left anterior descending coronary artery |
| | | | K45.4 | Anastomosis of mammary artery to coronary artery NEC |
| | | | K45.5 | Anastomosis of thoracic artery to coronary artery NEC |
| | | | K45.6 | Revision of connection of thoracic artery to coronary artery |
| | | | K45.8 | Other specified connection of thoracic artery to coronary artery |
| | | | K45.9 | Unspecified connection of thoracic artery to coronary artery |
| | | | K49 | Transluminal balloon angioplasty of coronary artery |
| | | | K49.1 | Percutaneous transluminal balloon angioplasty of one coronary artery |
| | | | K49.2 | Percutaneous transluminal balloon angioplasty of multiple coronary arteries |
| | | | K49.3 | Percutaneous transluminal balloon angioplasty of bypass graft of coronary artery |
| | | | K49.4 | Percutaneous transluminal cutting balloon angioplasty of coronary artery |
| | | | K49.8 | Other specified transluminal balloon angioplasty of coronary artery |
| | | | K49.9 | Unspecified transluminal balloon angioplasty of coronary artery |
| | | | K50 | Other therapeutic transluminal operations on coronary artery |
| | | | K50.1 | Percutaenous transluminal laser coronary angioplasty |
| | | | K50.2 | Percutaneous transluminal coronary thrombolysis using streptokinase |
| | | | K50.3 | Percutaneous transluminal injection of therapeutic substance into coronary artery NEC |
| | | | K50.4 | Percutaenous transluminal atherectomy of coronary artery |
| | | | K50.8 | Other specified other therapeutic transluminal operations on coronary artery |
| | | | K50.9 | Unspecified other therapeutic transluminal operations on coronary artery |
| | | | K75 | Percutaneous transluminal balloon angioplasty and insertion of stent into coronary artery |

| | | | | |
|---|---|---|---|---|
| | | | K75.1 | Percutaneous transluminal balloon angioplasty and insertion of 1-2 drug-eluting stents into coronary artery |
| | | | K75.2 | Percutaneous transluminal balloon angioplasty and insertion of 3 or more drug-eluting stents into coronary artery |
| | | | K75.3 | Percutaneous transluminal balloon angioplasty and insertion of 1-2 stents into coronary artery |
| | | | K75.4 | Percutaneous transluminal balloon angioplasty and insertion of 3 or more stents into coronary artery NEC |
| | | | K75.8 | Other specified percutaenous transluminal balloon angioplasty and insertion of stent into coronary artery |
| | | | K75.9 | Unspecified percutaenous transluminal balloon angioplasty and insetion of stent into coronary artery |
| | | I42 | | Cardiomyopathy |
| | | I42.0 | | Dilated cardiomyopathy |
| | 425.11 | I42.1 | | Obstructive hypertrophic cardiomyopathy |
| | 425.18 | I42.2 | | Other hypertrophic cardiomyopathy |
| | 425 | I42.3 | | Endomyocardial (eosinophilic) disease |
| | 425.3 | I42.4 | | Endocardial fibroelastosis |
| | 425.4 | I42.5 | | Other restrictive cardiomyopathy |
| | 425.5 | I42.6 | | Alcoholic cardiomyopathy |
| | 425.9 | I42.7 | | Cardiomyopathy due to drugs and other external agents |
| | 425.2/425.4 | I42.8 | | Other cardiomyopathies |
| | 425.4/425.9 | I42.9 | | Cardiomyopathy, unspecified |
| | 425.8 | I43 | | Cardiomyopathy in diseases classified elsewhere |
| | | I43.0 | | Cardiomyopathy in infectious and parasitic diseases classified elsewhere |
| | 425.7 | I43.1 | | Cardiomyopathy in metabolic diseases |
| | | I43.2 | | Cardiomyopathy in nutritional diseases |
| | | I43.8 | | Cardiomyopathy in other diseases classified elsewhere |
| | | I50 | | Heart failure |
| | 428.0 | I50.0 | | Congestive heart failure |
| | 428.1 | I50.1 | | Left ventricular failure |
| | | I13.0 | | Hypertensive heart and renal disease with both (congestive) heart failure |
| | | I13.2 | | Hypertensive heart and renal disease with both (congestive) heart failure and renal failure |
| | | | K59.6 | Implantation of cardioverter defibrillator using three electrode leads |
| | | | K61.7 | Implantation of biventricular cardiac pacemaker system |

| | | | | |
|---|---|---|---|---|
| | | | K60.7 | Implantation of intravenous biventricular cardiac pacemaker system |
| | 428.0/428.9 | I50.9 | | Heart failure, unspecified |
| | 427.3 | I48 | | Atrial fibrillation |
| | 427.31 | I48.0 | | Paroxysmal atrial fibrillation |
| | | I48.1 | | Persistent atrial fibrillation |
| | | I48.2 | | Chronic atrial fibrillation |
| | 427.32 | I48.3 | | Typical atrial flutter |
| | | I48.4 | | Atypical atrial flutter |
| | | I48.9 | | Atrial fibrillation and atrial flutter, unspecified |
| | | | K62.1 | Percutaneous radiofrequency catheter ablation for atrial fibrillation |
| | | | K62.2 | Percutaneous radiofrequency catheter ablation for atrial fibrillation |
| | | | K62.3 | Percutaneous radiofrequency catheter ablation for atrial fibrillation |
| | | | K62.4 | Percutaneous radiofrequency catheter ablation for atrial fibrillation |
| | 427.1 | I47.2 | | Ventricular tachycardia |
| | | I47.0 | | Re-entry ventricular tachycardia |
| | | I46.0 | | Cardiac arrest with successful resuscitation |
| | | I49.0 | | Ventricular fibrillation and flutter |
| | | I44.1 | | Atrioventricular block, second degree |
| | | I44.2 | | Atrioventricular block, complete |
| | | I44.0 | | Atrioventricular block, first degree |
| | | I44.7 | | Left bundle-branch block, unspecified |
| | 427.9 | I49.9 | | Cardiac arrhythmia, unspecified |
| | 427.5 | I46.9 | | Cardiac arrest, unspecified |
| | | I46.1 | | Sudden cardiac death, so described |
| | | G45 | | Transient cerebral ischaemic attacks and related syndromes |
| | | G45.0 | | Vertebro-basilar artery syndrome |
| | | G45.3 | | Amaurosis fugax |
| | | G45.8 | | Other transient cerebral ischaemic attacks and related |
| | | G45.9 | | Transient cerebral ischaemic attack, unspecified |
| | | I63 | | Cerebral infarction |
| | 434.91 | I63.0 | | Cerebral infarction due to thrombosis of precerebral arteries |
| | | I63.1 | | Cerebral infarction due to embolism of precerebral arteries |
| | | I63.2 | | Cerebral infarction due to unspecified occlusion or stenosis of precerebral arteries |
| | 434.01 | I63.3 | | Cerebral infarction due to thrombosis of cerebral arteries |
| | 434.11 | I63.4 | | Cerebral infarction due to embolism of cerebral arteries |
| | | I63.5 | | Cerebral infarction due to unspecified occlusion or stenosis of cerebral arteries |
| | | I63.8 | | Other cerebral infarction |

| | | | | |
| --- | --- | --- | --- | --- |
| | | I63.9 | | Cerebral infarction, unspecified |
| | | I61 | | Intracerebral haemorrhage |
| | | I61.0 | | Intracerebral haemorrhage in hemisphere, subcortical |
| | | I61.1 | | Intracerebral haemorrhage in hemisphere, cortical |
| | | I61.2 | | Intracerebral haemorrhage in hemisphere, unspecified |
| | | I61.3 | | Intracerebral haemorrhage in brain stem |
| | | I61.4 | | Intracerebral haemorrhage in cerebellum |
| | | I61.5 | | Intracerebral haemorrhage, intraventricular |
| | | I61.6 | | Intracerebral haemorrhage, multiple localised |
| | | I61.8 | | Other intracerebral haemorrhage |
| | | I61.9 | | Intracerebral haemorrhage, unspecified |
| | 436 | I64 | | Stroke, not specified as haemorrhage or infarction |
| | | I70 | | Atherosclerosis |
| | | I70.0 | | Atherosclerosis of aorta |
| | | I70.00 | | Atherosclerosis of aorta (without gangrene) |
| | | I70.01 | | Atherosclerosis of aorta (with gangrene) |
| | | I70.2 | | Atherosclerosis of arteries of the extremities |
| | | I70.20 | | Atherosclerosis of arteries of extremities (without gangrene) |
| | | I70.21 | | Atherosclerosis of arteries of extremities (with gangrene) |
| | | I70.8 | | Atherosclerosis of other arteries |
| | | I70.80 | | Atherosclerosis of other arteries (without gangrene) |
| | | I73 | | Other peripheral vascular diseases |
| | | I73.0 | | Raynaud's syndrome |
| | | I73.1 | | Thromboangiitis obliterans [Buerger] |
| | | I73.8 | | Other specified peripheral vascular diseases |
| | | I73.9 | | Peripheral vascular disease, unspecified |
| | | I74 | | Arterial embolism and thrombosis |
| | | I74.0 | | Embolism and thrombosis of abdominal aorta |
| | | I74.1 | | Embolism and thrombosis of other and unspecified parts of aorta |
| | | I74.2 | | Embolism and thrombosis of arteries of the upper extremities |
| | | I74.3 | | Embolism and thrombosis of arteries of the lower extremities |
| | | I74.4 | | Embolism and thrombosis of arteries of extremities, unspecified |
| | | I74.5 | | Embolism and thrombosis of iliac artery |
| | | I74.8 | | Embolism and thrombosis of other arteries |
| | | I74.9 | | Embolism and thrombosis of unspecified artery |
| | | I71 | | Aortic aneurysm and dissection |
| | | I71.0 | | Dissection of aorta [any part] |
| | | I71.1 | | Thoracic aortic aneurysm, ruptured |

| | | | | |
| --- | --- | --- | --- | --- |
| | | I71.2 | | Thoracic aortic aneurysm, without mention of rupture |
| | | I71.3 | | Abdominal aortic aneurysm, ruptured |
| | | I71.4 | | Abdominal aortic aneurysm, without mention of rupture |
| | | I71.5 | | Thoracoabdominal aortic aneurysm, ruptured |
| | | I71.6 | | Thoracoabdominal aortic aneurysm, without mention of rupture |
| | | I71.8 | | Aortic aneurysm of unspecified site, ruptured |
| | | I71.9 | | Aortic aneurysm of unspecified site, without mention of rupture |
| | | I11 | | Hypertensive heart disease |
| | | I11.0 | | Hypertensive heart disease with (congestive) heart failure |
| | | I11.9 | | Hypertensive heart disease without (congestive) heart failure |
| | | I34 | | Nonrheumatic mitral valve disorders |
| | | I34.0 | | Mitral (valve) insufficiency |
| | | I34.1 | | Mitral (valve) prolapse |
| | | I34.2 | | Nonrheumatic mitral (valve) stenosis |
| | | I34.8 | | Other nonrheumatic mitral valve disorders |
| | | I34.9 | | Nonrheumatic mitral valve disorder, unspecified |
| | | I35 | | Nonrheumatic aortic valve disorders |
| | | I35.0 | | Aortic (valve) stenosis |
| | | I35.1 | | Aortic (valve) insufficiency |
| | | I35.2 | | Aortic (valve) stenosis with insufficiency |
| | | I35.8 | | Other aortic valve disorders |
| | | I35.9 | | Aortic valve disorder, unspecified |
| | | I36 | | Nonrheumatic tricuspid valve disorders |
| | | I36.0 | | Nonrheumatic tricuspid (valve) stenosis |
| | | I36.1 | | Nonrheumatic tricuspid (valve) insufficiency |
| | | I36.8 | | Other nonrheumatic tricuspid valve disorders |
| | | I36.9 | | Nonrheumatic tricuspid valve disorder, unspecified |
| | | I37 | | Pulmonary valve disorders |
| | | I37.0 | | Pulmonary valve stenosis |
| | | I37.1 | | Pulmonary valve insufficiency |
| | | I37.2 | | Pulmonary valve stenosis with insufficiency |
| | | I37.8 | | Other pulmonary valve disorders |
| | | I37.9 | | Pulmonary valve disorder, unspecified |
| | | Q20 | | Congenital malformations of cardiac chambers and connexions |
| | | Q20.0 | | Common arterial trunk |
| | | Q20.1 | | Double outlet right ventricle |
| | | Q20.2 | | Double outlet left ventricle |
| | | Q20.3 | | Discordant ventriculoarterial connexion |
| | | Q20.4 | | Double inlet ventricle |
| | | Q20.5 | | Discordant atrioventricular connexion |
| | | Q20.6 | | Isomerism of atrial appendages |
| | | Q20.8 | | Other congenital malformations of cardiac chambers and connexions |

| | | | | |
|---|---|---|---|---|
| | | Q20.9 | | Congenital malformation of cardiac chambers and connexions, unspecified |
| | | Q21 | | Congenital malformations of cardiac septa |
| | | Q21.0 | | Ventricular septal defect |
| | | Q21.1 | | Atrial septal defect |
| | | Q21.2 | | Atrioventricular septal defect |
| | | Q21.3 | | Tetralogy of Fallot |
| | | Q21.4 | | Aortopulmonary septal defect |
| | | Q21.8 | | Other congenital malformations of cardiac septa |
| | | Q21.9 | | Congenital malformation of cardiac septum, unspecified |
| | | Q22 | | Congenital malformations of pulmonary and tricuspid valves |
| | | Q22.1 | | Congenital pulmonary valve stenosis |
| | | Q22.2 | | Congenital pulmonary valve insufficiency |
| | | Q22.4 | | Congenital tricuspid stenosis |
| | | Q22.5 | | Ebstein's anomaly |
| | | Q22.8 | | Other congenital malformations of tricuspid valve |
| | | Q22.9 | | Congenital malformation of tricuspid valve, unspecified |
| | | Q23 | | Congenital malformations of aortic and mitral valves |
| | | Q23.0 | | Congenital stenosis of aortic valve |
| | | Q23.1 | | Congenital insufficiency of aortic valve |
| | | Q23.2 | | Congenital mitral stenosis |
| | | Q23.3 | | Congenital mitral insufficiency |
| | | Q23.4 | | Hypoplastic left heart syndrome |
| | | Q23.8 | | Other congenital malformations of aortic and mitral valves |
| | | Q23.9 | | Congenital malformation of aortic and mitral valves, unspecified |
| | | Q24 | | Other congenital malformations of heart |
| | | Q24.0 | | Dextrocardia |
| | | Q24.1 | | Levocardia |
| | | Q24.3 | | Pulmonary infundibular stenosis |
| | | Q24.4 | | Congenital subaortic stenosis |
| | | Q24.5 | | Malformation of coronary vessels |
| | | Q24.6 | | Congenital heart block |
| | | Q24.8 | | Other specified congenital malformations of heart |
| | | Q24.9 | | Congenital malformation of the heart, unspecified |
| | | B33.2 | | Viral carditis |
| | | I40.0 | | Acute myocarditis |
| | | I40.1 | | Isolated myocarditis |
| | | I40.8 | | Other acute myocarditis |
| | | I40.9 | | Acute myocarditis, unspecified |
| | | I41.1 | | Myocarditis in viral diseases classified elsewhere |

| | | | | |
|---|---|---|---|---|
| | | I41.2 | | Myocarditis in other infectious and parasitic diseases classified elsewhere |
| | | I41.8 | | Myocarditis in other diseases classified elsewhere |
| | | I51.4 | | Myocarditis, unspecified |
| | | K59 | | Cardioverter defibrillator introduced through vein |
| | | K59.1 | | Implantation of cardioverter defibrillator using one electrode lead |
| | | K59.2 | | Implantation of cardioverter defibrillator using two electrode leads |
| | | K59.3 | | Resiting of lead of cardioverter defibrillator |
| | | K59.4 | | Renewal of cardioverter defibrillator |
| | | K59.8 | | Other specified cardioverter defibrillator introduced through the vein |
| | | K59.9 | | Unspecified cardioverter defibrillator introduced through the vein |
| | | K72 | | Other cardioverter defibrillator |
| | | K72.1 | | Implantation of subcutaenous cardioverter defibrillator |
| | | K72.3 | | Renewal of subcutaneous cardioverter defibrillator |
| | | I44.3 | | Other and unspecified atrioventricular block |
| | | I44.4 | | Left anterior fascicular block |
| | | I44.5 | | Left posterior fascicular block |
| | | I44.6 | | Other and unspecified fascicular block |
| | | I45.0 | | Right fascicular block |
| | | I45.1 | | Other and unspecified right bundle-branch block |
| | | I45.2 | | Bifascicular block |
| | | I45.3 | | Trifascicular block |
| | | I45.4 | | Nonspecific intraventricular block |
| | | I45.5 | | Other specified heart block |
| | | I45.6 | | Preexcitation syndrome |
| | | I45.8 | | Other specified conduction disorders |
| | | I45.9 | | Conduction disorder, unspecified |
| Conduction disorders | | I44.1 | | Atrioventricular block, second degree |
| | | I44.2 | | Atrioventricular block, complete |
| | | I44.0 | | Atrioventricular block, first degree |
| | | I44.3 | | Other and unspecified atrioventricular block |
| | | I44.4 | | Left anterior fascicular block |
| | | I44.5 | | Left posterior fascicular block |
| | | I44.6 | | Other and unspecified fascicular block |
| | | I45.0 | | Right fascicular block |
| | | I45.1 | | Other and unspecified right bundle-branch block |
| | | I45.2 | | Bifascicular block |
| | | I45.3 | | Trifascicular block |
| | | I45.4 | | Nonspecific intraventricular block |
| | | I45.5 | | Other specified heart block |

| | | | | |
|---|---|---|---|---|
| | | I45.6 | | Preexcitation syndrome |
| | | I45.8 | | Other specified conduction disorders |
| | | I45.9 | | Conduction disorder, unspecified |
| | | I44.7 | | Left bundle-branch block, unspecified |
| Cardiomyopathy | | I42 | | Cardiomyopathy |
| | | I42.0 | | Dilated cardiomyopathy |
| | 425.11 | I42.1 | | Obstructive hypertrophic cardiomyopathy |
| | 425.18 | I42.2 | | Other hypertrophic cardiomyopathy |
| | 425 | I42.3 | | Endomyocardial (eosinophilic) disease |
| | 425.3 | I42.4 | | Endocardial fibroelastosis |
| | 425.4 | I42.5 | | Other restrictive cardiomyopathy |
| | 425.5 | I42.6 | | Alcoholic cardiomyopathy |
| | 425.9 | I42.7 | | Cardiomyopathy due to drugs and other external agents |
| | 425.2/425.4 | I42.8 | K166 | Other cardiomyopathies |
| | 425.4/425.9 | I42.9 | | Cardiomyopathy, unspecified |
| | 425.8 | I43 | | Cardiomyopathy in diseases classified elsewhere |
| | | I43.0 | | Cardiomyopathy in infectious and parasitic diseases classified elsewhere |
| | 425.7 | I43.1 | | Cardiomyopathy in metabolic diseases |
| | | I43.2 | | Cardiomyopathy in nutritional diseases |
| | | I43.8 | | Cardiomyopathy in other diseases classified elsewhere |
| IHD | 411.1 | I20 | | Unstable angina |
| | | I20.0 | | Unstable angina |
| | | I20.9 | | Angina pectoris, unspecified |
| | | I21 | | Acute myocardial infarction |
| | 410.11 | I21.0 | | Acute transmural myocardial infarction of anterior wall |
| | 410.41 | I21.1 | | Acute transmural myocardial infarction of inferior wall |
| | 410.81 | I21.2 | | Acute transmural myocardial infarction of other sites |
| | 410.91 | I21.3 | | Acute transmural myocardial infarction of unspecified site |
| | 410.71 | I21.4 | | Acute subendocardial myocardial infarction |
| | | I21.9 | | Acute myocardial infarction, unspecified |
| | | I22 | | Subsequent myocardial infarction |
| | 410.01/410.11 | I22.0 | | Subsequent myocardial infarction of anterior wall |
| | 410.21/410.31/410.41 | I22.1 | | Subsequent myocardial infarction of inferior wall |
| | 410.51/410.61/410.81 | I22.8 | | Subsequent myocardial infarction of other sites |
| | | I22.9 | | Subsequent myocardial infarction of unspecified site |

| | | | | |
|---|---|---|---|---|
| | | I24 | | Other acute ischaemic heart diseases |
| | | I24.0 | | Coronary thrombosis not resulting in myocardial infarction |
| | 411.89 | I24.8 | | Other forms of acute ischaemic heart disease |
| | | I24.9 | | Acute ischaemic heart disease, unspecified |
| | | I25 | | Chronic ischaemic heart disease |
| | 429.2 | I25.0 | | Atherosclerotic cardiovascular disease, so described |
| | 414.0 | I25.1 | | Atherosclerotic heart disease |
| | | I25.2 | | Old myocardial infarction |
| | 414.10/414.19 | I25.3 | | Aneurysm of heart |
| | | I25.4 | | Coronary artery aneurysm |
| | 414.8 | I25.5 | | Ischaemic cardiomyopathy |
| | | I25.6 | | Silent myocardial ischaemia |
| | | I25.8 | | Other forms of chronic ischaemic heart disease |
| | 414.8/414.9 | I25.9 | | Chronic ischaemic heart disease, unspecified |
| | | | K40 | Saphenous vein graft replacement of coronary artery |
| | | | K40.1 | Saphenous vein graft replacement of one coronary artery |
| | | | K40.2 | Saphenous vein graft replacement of two coronary arteries |
| | | | K40.3 | Saphenous vein graft replacement of three coronary arteries |
| | | | K40.4 | Saphenous vein graft replacement of four or more coronary arteries |
| | | | K40.9 | Unspecified saphenous vein graft replacement of coronary artery |
| | | | K41 | Other autograft replacement of coronary artery |
| | | | K41.1 | Autograft replacement of one coronary artery NEC |
| | | | K41.2 | Autograft replacement of two coronary arteries NEC |
| | | | K41.3 | Autograft replacement of three coronary arteries NEC |
| | | | K41.4 | Autograft replacement of four or more coronary arteries NEC |
| | | | K42 | Allograft replacement of coronary artery |
| | | | K42.4 | Allograft replacement of four or more coronary arteries |
| | | | K44 | Other replacement of coronary artery |
| | | | K44.1 | Replacement of coronary arteries using multiple methods |
| | | | K44.2 | Revision of replacement of coronary artery |
| | | | K44.9 | Unspecified other replacement of coronary artery |
| | | | K45 | Connection of thoracic artery to coronary artery |

| | | | | |
|---|---|---|---|---|
| | | | K45.1 | Double anastomosis of mammary arteries to coronary arteries |
| | | | K45.2 | Double anastomosis of thoracic arteries to coronary arteries NEC |
| | | | K45.3 | Anastomosis of mammary artery to left anterior descending coronary artery |
| | | | K45.4 | Anastomosis of mammary artery to coronary artery NEC |
| | | | K45.5 | Anastomosis of thoracic artery to coronary artery NEC |
| | | | K45.6 | Revision of connection of thoracic artery to coronary artery |
| | | | K45.8 | Other specified connection of thoracic artery to coronary artery |
| | | | K45.9 | Unspecified connection of thoracic artery to coronary artery |
| | | | K49 | Transluminal balloon angioplasty of coronary artery |
| | | | K49.1 | Percutaneous transluminal balloon angioplasty of one coronary artery |
| | | | K49.2 | Percutaneous transluminal balloon angioplasty of multiple coronary arteries |
| | | | K49.3 | Percutaneous transluminal balloon angioplasty of bypass graft of coronary artery |
| | | | K49.4 | Percutaneous transluminal cutting balloon angioplasty of coronary artery |
| | | | K49.8 | Other specified transluminal balloon angioplasty of coronary artery |
| | | | K49.9 | Unspecified transluminal balloon angioplasty of coronary artery |
| | | | K50 | Other therapeutic transluminal operations on coronary artery |
| | | | K50.1 | Percutaenous transluminal laser coronary angioplasty |
| | | | K50.2 | Percutaneous transluminal coronary thrombolysis using streptokinase |
| | | | K50.3 | Percutaneous transluminal injection of therapeutic substance into coronary artery NEC |
| | | | K50.4 | Percutaenous transluminal atherectomy of coronary artery |
| | | | K50.8 | Other specified other therapeutic transluminal operations on coronary artery |
| | | | K50.9 | Unspecified other therapeutic transluminal operations on coronary artery |
| | | | K75 | Percutaneous transluminal balloon angioplasty and insertion of stent into coronary artery |
| | | | K75.1 | Percutaneous transluminal balloon angioplasty and insertion of 1-2 drug-eluting stents into coronary artery |

| | | | | |
|---|---|---|---|---|
| | | | K75.2 | Percutaneous transluminal balloon angioplasty and insertion of 3 or more drug-eluting stents into coronary artery |
| | | | K75.3 | Percutaneous transluminal balloon angioplasty and insertion of 1-2 stents into coronary artery |
| | | | K75.4 | Percutaneous transluminal balloon angioplasty and insertion of 3 or more stents into coronary artery NEC |
| | | | K75.8 | Other specified percutaenous transluminal balloon angioplasty and insertion of stent into coronary artery |
| | | | K75.9 | Unspecified percutaenous transluminal balloon angioplasty and insetion of stent into coronary artery |
| HF | | I50 | | Heart failure |
| | 428.0 | I50.0 | | Congestive heart failure |
| | 428.1 | I50.1 | | Left ventricular failure |
| | | I13.0 | | Hypertensive heart and renal disease with both (congestive) heart failure |
| | | I13.2 | | Hypertensive heart and renal disease with both (congestive) heart failure and renal failure |
| | | | K59.6 | Implantation of cardioverter defibrillator using three electrode leads |
| | | | K61.7 | Implantation of biventricular cardiac pacemaker system |
| | | | K60.7 | Implantation of intravenous biventricular cardiac pacemaker system |
| | 428.0/428.9 | I50.9 | | Heart failure, unspecified |
| AF | 427.3 | I48 | | Atrial fibrillation |
| | 427.31 | I48.0 | | Paroxysmal atrial fibrillation |
| | | I48.1 | | Persistent atrial fibrillation |
| | | I48.2 | | Chronic atrial fibrillation |
| | 427.32 | I48.3 | | Typical atrial flutter |
| | | I48.4 | | Atypical atrial flutter |
| | | I48.9 | | Atrial fibrillation and atrial flutter, unspecified |
| | | | K62.1 | Percutaneous radiofrequency catheter ablation for atrial fibrillation |
| | | | K62.2 | Percutaneous radiofrequency catheter ablation for atrial fibrillation |
| | | | K62.3 | Percutaneous radiofrequency catheter ablation for atrial fibrillation |
| | | | K62.4 | Percutaneous radiofrequency catheter ablation for atrial fibrillation |

CVD, cardiovascular disease. ICD, International classification of diseases. OPCS4, Classification of Interventions and Procedures. AF, atrial fibrillation. HF, heart failure. CD, conduction disorders. IHD, ischemic heart disease.

**Supplementary Table 2: Set of ECG indices calculated from each median beat**

| Feature | Description | ISSN | Function |
| --- | --- | --- | --- |
| Planarity of the P-wave VCG Loop | Derived from the singular value decomposition of the three orthogonal VCG leads, as $\varphi = \lambda_3/(\lambda_1 + \lambda_2)$ | 1424-8220 | Atrial depolarization |
| Roundness of the P-wave VCG Loop | Derived from the singular value decomposition of the three orthogonal VCG leads, as $\rho = \lambda_2/\lambda_1$ | 1424-8220 | Atrial depolarization |
| X axis of the P-wave VCG Loop | X axis of the P-wave VCG vector | 1424-8220 | Atrial depolarization |
| Y axis of the P-wave VCG Loop | Y axis of the P-wave VCG vector | 1424-8220 | Atrial depolarization |
| Z axis of the P-wave VCG Loop | Z axis of the P-wave VCG vector | 1424-8220 | Atrial depolarization |
| P-wave Amplitude, uV | Measured as the maximum vertical distance in the P wave | 1424-8220 | Atrial depolarization |
| P-wave duration, ms | Measured from the start of the P wave to its end | 1424-8220 | Atrial depolarization |
| P-wave Hermite Width, ms | Width of the Hermite Function's reconstruction of the P wave | 1558-2531 | Atrial depolarization |
| P-wave Hermite Error | Error of the Hermite Function's reconstruction of the P wave | 1558-2531 | Atrial depolarization |
| P-wave Hermite Base 1 | Base 1 of the Hermite Function's reconstruction of the P wave | 1558-2531 | Atrial depolarization |
| P-wave Hermite Base 2 | Base 2 of the Hermite Function's reconstruction of the P wave | 1558-2531 | Atrial depolarization |
| PR Interval, ms | Time between P-wave onset and QRS onset | 1424-8220 | Atrial depolarization |
| QRS Amplitude, uV | Measured as the maximum vertical distance in the QRS complex | 1746-8094 | Ventricular depolarization |
| QRS duration, ms | Measured from the start of the QRS complex to its end | 0195-668X | Ventricular depolarization |
| QRS Hermite Width, ms | Width of the Hermite Function's reconstruction of the QRS | 1558-2531 | Ventricular depolarization |
| QRS Hermite Error | Error of the Hermite Function's reconstruction of the QRS | 1558-2531 | Ventricular depolarization |
| QRS Hermite Base 1 | Base 1 of the Hermite Function's reconstruction of the QRS | 1558-2531 | Ventricular depolarization |
| QRS Hermite Base 2 | Base 2 of the Hermite Function's reconstruction of the QRS | 1558-2531 | Ventricular depolarization |
| QRS Hermite Base 3 | Base 3 of the Hermite Function's reconstruction of the QRS | 1558-2531 | Ventricular depolarization |
| QRS Hermite Base 4 | Base 4 of the Hermite Function's reconstruction of the QRS | 1558-2531 | Ventricular depolarization |
| QRS-T angle | The angle between the spatial QRS and T-wave VCG loop mean and maximal amplitudes | 1746-8094 | Ventricular repolarization |
| QT dispersion, ms | Difference between the maximum and minimum QT interval among the 12 leads | 0009-7322 | Ventricular repolarization |
| ST-segment Area, $uV^2$ | Area under the ST segment | 1746-8094 | Ventricular repolarization |
| ST-segment Amplitude, uV | Quantified as the average of the ST segment. Computed at 50ms after the J point (estimated 20ms after QRS offset). In instances where QRS offset was not specified, the calculation initiated at 50ms + 1.3 times the square root of the RR interval, extending until 50ms later. | 1746-8094 | Ventricular repolarization |
| T-wave Amplitude, uV | Measured as the maximum vertical distance in the T wave | 0735-1097 | Ventricular repolarization |
| QTc Interval, ms | Prolonged heart rate-corrected QT interval, measured from the beginning of the QRS complex to the end of the T-wave. Heart rate correction was performed by the Bazett's formula ($QT/\sqrt{RRinterval} = QTc$) | 0022-0736 | Ventricular repolarization |
| Tpec Interval, ms | Measured from the start of the T wave to the end, divided by the squared root of the RR interval | 1547-5271 | Ventricular repolarization |
| T-wave Hermite Width, ms | Width of the Hermite Function's reconstruction of the T-wave | 1558-2531 | Ventricular repolarization |
| T-wave Hermite Error | Error of the Hermite Function's reconstruction of the T-wave | 1558-2531 | Ventricular repolarization |
| T-wave Hermite Base 1 | Base 1 of the Hermite Function's reconstruction of the T-wave | 1558-2531 | Ventricular repolarization |
| T-wave Hermite Base 2 | Base 2 of the Hermite Function's reconstruction of the T-wave | 1558-2531 | Ventricular repolarization |
| TMV Index | Measured comparing the average T-wave from each | 2047-9980 | Ventricular repolarization |
| TMV Index (T-peak to T-end)[r] | TMV index measured over the Tpeak to T end interval | 2047-9980 | Ventricular repolarization |
| Ratio T-wave Amplitude vs QRS Amplitude | Ratio between the amplitudes of the T and QRS | - | Ventricular repolarization |
| RR Interval, ms | Time interval elapsed between two successive R-waves of the QRS signal on the ECG | 0018-9294 | |

ISSN, international standard serial number. ECG, electrocardiogram. VCG, vectorcardiographic. QTc, corrected QT interval. Tpec, corrected T-peak to T-end interval. TMV, t-wave's morphological variations index. ms, miliseconds. uV, micro-volts.

**Supplementary Table 3. Contribution of ECG indices to the clustering process by the Random Forest analysis**

| ECG index | Importance index |
| --- | --- |
| QRS Hermite Base 2 (Lead II) | 1221.54 |
| QRS Hermite Base 2 (aVF) | 1158.07 |
| QRS Hermite Base 4 (V6) | 1084.25 |
| QRS Hermite Base 2 (V5) | 1080.73 |
| QRS Hermite Base 1 (Lead II) | 1037.75 |
| QRS Hermite Base 2 (V6) | 837.87 |
| QRS Hermite Base 3 (V6) | 736.09 |
| QRS Hermite Base 1 (V6) | 714.88 |
| QRS Hermite Base 4 (Lead II) | 688.07 |
| T-wave Hermite Error (aVR) | 582.13 |
| T-wave Hermite Base 1 (aVR) | 568.21 |
| QRS Hermite Base 4 (aVR) | 560.80 |
| QRS Hermite Base 1 (Lead III) | 549.43 |
| T-wave Amplitude (aVR) | 493.70 |
| T-wave Hermite Error (Lead II) | 488.61 |
| TMV index (Lead II) | 475.79 |
| QRS Hermite Base 3 (aVR) | 457.25 |
| QRS Hermite Base 2 (aVR) | 417.46 |
| T-wave Hermite Base 1 (Lead I) | 405.82 |
| TMV index (V6) | 400.78 |
| QRS Hermite Base 1 (aVR) | 376.96 |
| QRS Hermite Base 2 (Lead III) | 342.04 |
| TMV index (aVR) | 339.79 |
| T-wave Amplitude (aVF) | 330.40 |
| QRS Hermite Base 3 (V5) | 326.28 |
| T-wave Hermite Base 1 (Lead II) | 322.87 |
| QRS duration (V4) | 321.70 |
| QRS Hermite Base 3 (Lead II) | 320.03 |
| QRS duration (V5) | 276.13 |
| QRS Hermite Base 4 (V5) | 275.86 |
| QRS Hermite Width (aVR) | 255.57 |
| TMV index (Lead I) | 246.05 |
| TMV index (V4) | 238.72 |
| T-wave Hermite Error (Lead I) | 236.34 |
| QRS duration (V6) | 232.46 |
| T-wave Amplitude (V4) | 210.17 |
| T-wave Hermite Base 2 (V6) | 205.72 |
| QRS duration (Lead I) | 201.51 |
| Tpec interval (V4) | 177.50 |
| QRS Hermite Width (Lead I) | 177.37 |
| QRS Hermite Width (V4) | 169.65 |
| T-wave Hermite Base 2 (Lead II) | 146.50 |
| T-wave Amplitude (V3) | 145.68 |

| | |
| --- | --- |
| QRS Hermite Error (aVR) | 142.90 |
| T-wave Amplitude (V6) | 140.40 |
| T-wave Hermite Error (aVF) | 139.57 |
| TMV index (aVF) | 138.09 |
| T-wave Amplitude (V2) | 135.20 |
| QRS duration (Lead II) | 135.09 |
| ST-segment area (V5) | 132.67 |
| QRS duration (V3) | 131.87 |
| QRS Hermite Width (Lead II) | 130.63 |
| QRS duration (V1) | 128.96 |
| T-wave Hermite Base 2 (aVR) | 127.30 |
| T-wave Hermite Base 2 (V5) | 126.84 |
| QRS duration (aVR) | 124.11 |
| T-wave Hermite Width (V4) | 123.41 |
| Tpec interval (V6) | 121.40 |
| QRS Hermite Base 4 (aVF) | 120.06 |
| QRS Hermite Base 1 (V3) | 119.17 |
| T-wave Hermite Error (V4) | 118.45 |
| P-wave Hermite Base 1 (aVR) | 116.04 |
| QRS Hermite Base 3 (aVF) | 114.87 |
| QRS Hermite Base 1 (Lead I) | 114.62 |
| T-wave Hermite Width (V6) | 114.57 |
| QRS Hermite Error (Lead I) | 114.07 |
| QRS Hermite Base 1 (V1) | 112.21 |
| QRS Hermite Base 1 (aVL) | 111.88 |
| T-wave Amplitude (Lead I) | 111.62 |
| Tpec interval (Lead II) | 111.23 |
| Ratio T-wave vs QRS Amplitude (V3 | 109.92 |
| QRS Hermite Base 2 (V1) | 106.88 |
| QRS Hermite Base 2 (aVL) | 105.04 |
| ST-segment area (V6) | 105.01 |
| QRS duration (aVF) | 101.93 |
| QRS Hermite Base 3 (V4) | 101.77 |
| P-wave Hermite Base 1 (Lead I) | 99.84 |
| ST-segment Amplitude (V1) | 99.80 |
| T-wave Hermite Base 1 (aVF) | 97.77 |
| QTc interval (aVF) | 94.12 |
| QRS Hermite Base 3 (Lead I) | 92.97 |
| T-wave Hermite Base 1 (Lead III) | 89.72 |
| QRS Hermite Base 3 (Lead III) | 89.60 |
| T-wave Hermite Base 1 (V1) | 89.17 |
| Tpec interval (V3) | 87.53 |
| T-wave Hermite Base 1 (aVL) | 84.66 |
| T-wave Hermite Base 2 (Lead I) | 82.62 |
| TMV index (V3) | 82.38 |
| T-wave Hermite Base 2 (V4) | 81.00 |
| [illegible]s of the P-wave Vectorcardiographic [illegible] | 78.17 |

| | |
| --- | --- |
| Tpec interval (aVF) | 77.35 |
| ST-segment Amplitude (V2) | 75.86 |
| ST-segment area (V4) | 75.00 |
| QRS duration (V2) | 74.01 |
| T-wave Hermite Width (aVF) | 72.72 |
| QRS Amplitude (aVL) | 71.43 |
| T-wave Hermite Width (Lead I) | 70.84 |
| ST-segment area (V2) | 70.51 |
| [illegible]tio T-wave vs QRS Amplitude (Lead [illegible] | 69.52 |
| P-wave Hermite Base 1 (Lead II) | 69.48 |
| QRS Amplitude (V2) | 69.27 |
| QRS Amplitude (V1) | 69.09 |
| TMV index for Tpe (V4) | 69.00 |
| QRS Amplitude (aVR) | 68.16 |
| T-wave Hermite Base 1 (V4) | 68.10 |
| TMV index for Tpe (V5) | 65.66 |
| T-wave Hermite Width (V3) | 65.60 |
| QRS-T angle | 65.60 |
| T-wave Hermite Base 2 (aVF) | 64.00 |
| [illegible]tio T-wave vs QRS Amplitude (Lead [illegible] | 63.47 |
| QRS Hermite Base 2 (V3) | 62.86 |
| QTc interval (V2) | 62.33 |
| [illegible]atio T-wave vs QRS Amplitude (aV[illegible] | 62.02 |
| QRS Hermite Error (V4) | 61.34 |
| QRS Hermite Width (aVL) | 60.77 |
| QRS Hermite Base 2 (Lead I) | 60.55 |
| QRS duration (aVL) | 60.04 |
| [illegible]tio T-wave vs QRS Amplitude (Lead [illegible] | 59.84 |
| QRS Hermite Base 3 (V3) | 59.63 |
| QRS Hermite Base 4 (V1) | 57.65 |
| QRS Hermite Width (aVF) | 57.53 |
| T-wave Hermite Error (V3) | 57.16 |
| QRS Hermite Width (V3) | 57.00 |
| QRS Hermite Base 1 (V2) | 56.57 |
| TMV index for Tpe (V6) | 55.16 |
| QTc interval (V1) | 54.63 |
| Tpec interval (Lead I) | 54.57 |
| T-wave Amplitude (Lead III) | 54.46 |
| P-wave Hermite Error (Lead II) | 53.85 |
| QRS Hermite Base 4 (aVL) | 52.88 |
| P-wave Amplitude (V6) | 52.86 |
| TMV index for Tpe (Lead I) | 52.85 |
| T-wave Hermite Base 1 (V2) | 52.13 |
| QRS Hermite Error (V3) | 51.57 |
| T-wave Amplitude (aVL) | 51.41 |
| QRS Hermite Error (aVL) | 50.98 |
| TMV index for Tpe (V3) | 50.52 |

| | |
| --- | --- |
| TMV index for Tpe (Lead II) | 50.03 |
| Ratio T-wave vs QRS Amplitude (V2[illegible] | 49.95 |
| QRS Hermite Base 4 (Lead III) | 49.62 |
| [illegible]s of the P-wave Vectorcardiographic [illegible] | 49.27 |
| T-wave Hermite Base 2 (V3) | 48.25 |
| T-wave Hermite Base 2 (V1) | 47.86 |
| T-wave Hermite Error (aVL) | 47.58 |
| QTc interval (aVL) | 47.24 |
| TMV index (aVL) | 46.78 |
| TMV index (V2) | 46.60 |
| QRS Hermite Base 2 (V2) | 45.67 |
| TMV index for Tpe (aVF) | 45.52 |
| P-wave Hermite Error (aVR) | 45.51 |
| QRS Amplitude (Lead I) | 45.14 |
| QRS Hermite Base 4 (Lead I) | 44.63 |
| QRS Hermite Width (Lead III) | 44.38 |
| QRS Hermite Error (V2) | 43.90 |
| QRS Hermite Width (V1) | 43.76 |
| P-wave Hermite Base 1 (V1) | 43.31 |
| QRS Hermite Base 3 (aVL) | 43.22 |
| P-wave Hermite Error (V5) | 42.84 |
| QRS duration (Lead III) | 42.81 |
| P-wave Hermite Error (V6) | 42.68 |
| P-wave Hermite Base 1 (V4) | 42.67 |
| TMV index for Tpe (aVR) | 42.64 |
| T-wave Hermite Base 1 (V3) | 42.54 |
| P-wave Hermite Base 1 (V5) | 42.48 |
| QRS Hermite Base 4 (V2) | 42.34 |
| QRS Hermite Error (Lead II) | 42.27 |
| P-wave Hermite Base 1 (V6) | 42.18 |
| P-wave Amplitude (V4) | 41.91 |
| QT dispersion | 41.86 |
| Tpec interval (V2) | 41.39 |
| T-wave Hermite Base 2 (V2) | 41.25 |
| QRS Amplitude (Lead III) | 41.08 |
| T-wave Hermite Error (V2) | 40.90 |
| QRS Hermite Error (aVF) | 40.79 |
| P-wave Hermite Error (V4) | 40.77 |
| QRS Hermite Base 4 (V4) | 40.59 |
| ST-segment Amplitude (V3) | 40.48 |
| T-wave Hermite Width (V2) | 40.35 |
| TMV index for Tpe (V2) | 40.09 |
| P-wave Hermite Base 1 (aVL) | 39.85 |
| ST-segment area (V1) | 39.71 |
| T-wave Hermite Error (Lead III) | 39.69 |
| ST-segment area (Lead II) | 39.27 |
| QRS Hermite Error (V1) | 39.17 |

| | |
|---|---|
| ST-segment area (aVF) | 38.93 |
| TMV index (Lead III) | 38.80 |
| T-wave Hermite Base 2 (aVL) | 38.80 |
| P-wave Amplitude (Lead I) | 38.70 |
| ST-segment area (aVR) | 38.65 |
| QTc interval (Lead III) | 38.33 |
| [illegible]ess of the P-wave Vectorcardiograp[illegible] | 38.16 |
| QRS Hermite Error (Lead III) | 38.06 |
| Tpec interval (aVL) | 38.03 |
| P-wave Hermite Error (Lead I) | 37.80 |
| Tpec interval (V1) | 37.58 |
| T-wave Hermite Width (V1) | 37.44 |
| T-wave Hermite Width (aVL) | 37.36 |
| P-wave Hermite Base 1 (V3) | 37.01 |
| QRS Hermite Base 3 (V1) | 36.93 |
| QRS Hermite Width (V2) | 36.88 |
| TMV index for Tpe (aVL) | 36.87 |
| QRS Hermite Base 4 (V3) | 36.81 |
| ST-segment area (Lead I) | 36.69 |
| P-wave Hermite Error (aVF) | 36.36 |
| P-wave Hermite Base 1 (V2) | 36.34 |
| T-wave Hermite Error (V1) | 36.26 |
| P-wave Hermite Base 1 (aVF) | 36.00 |
| ST-segment area (V3) | 35.82 |
| P-wave Hermite Error (V3) | 35.75 |
| TMV index for Tpe (Lead III) | 35.34 |
| P-wave Hermite Width (Lead II) | 35.34 |
| T-wave Amplitude (V1) | 35.34 |
| [illegible]ty of the P-wave Vectorcardiograph | 35.23 |
| ST-segment Amplitude (aVL) | 35.09 |
| QRS Amplitude (V3) | 35.05 |
| QRS Hermite Base 3 (V2) | 34.86 |
| T-wave Hermite Width (Lead III) | 34.83 |
| QRS Amplitude (V4) | 34.45 |
| ST-segment area (aVL) | 34.29 |
| ST-segment area (Lead III) | 34.07 |
| TMV index for Tpe (V1) | 34.05 |
| P-wave Hermite Width (V6) | 34.02 |
| P-wave Hermite Base 2 (V3) | 33.84 |
| [illegible]atio T-wave vs QRS Amplitude (aV[illegible] | 33.74 |
| P-wave Hermite Width (aVR) | 33.52 |
| P-wave Hermite Width (V1) | 33.41 |
| P-wave Amplitude (aVL) | 33.23 |
| P-wave Hermite Width (V3) | 33.19 |
| Ratio T-wave vs QRS Amplitude (V1[illegible] | 33.11 |
| P-wave Hermite Base 2 (aVR) | 33.09 |
| P-wave Amplitude (V3) | 33.05 |

| | |
|---|---|
| P-wave Hermite Width (V5) | 33.02 |
| P-wave Hermite Width (Lead I) | 32.97 |
| P-wave Hermite Width (V4) | 32.91 |
| P-wave Hermite Base 2 (V4) | 32.83 |
| T-wave Hermite Base 2 (Lead III) | 32.78 |
| RR interval | 32.71 |
| P-wave Hermite Base 2 (Lead I) | 32.57 |
| P-wave Hermite Base 2 (V2) | 32.49 |
| P-wave Hermite Base 2 (Lead II) | 32.49 |
| P-wave Duration (aVR) | 32.46 |
| P-wave Hermite Base 2 (Lead III) | 32.39 |
| P-wave Hermite Base 2 (V1) | 32.15 |
| P-wave Hermite Base 2 (V5) | 31.99 |
| P-wave Hermite Error (V2) | 31.93 |
| P-wave Hermite Width (aVL) | 31.86 |
| P-wave Hermite Error (Lead III) | 31.53 |
| P-wave Duration (Lead I) | 31.53 |
| P-wave Hermite Base 2 (aVL) | 31.46 |
| P-wave Hermite Base 1 (Lead III) | 31.42 |
| P-wave Duration (V1) | 31.38 |
| P-wave Hermite Base 2 (aVF) | 31.26 |
| P-wave Hermite Width (aVF) | 31.25 |
| PR interval (Lead I) | 31.05 |
| P-wave Hermite Base 2 (V6) | 31.02 |
| P-wave Duration (V3) | 30.86 |
| P-wave Amplitude (Lead III) | 30.84 |
| P-wave Duration (Lead II) | 30.74 |
| P-wave Hermite Width (V2) | 30.71 |
| P-wave Hermite Width (Lead III) | 30.58 |
| P-wave Hermite Error (aVL) | 30.58 |
| P-wave Hermite Error (V1) | 30.13 |
| PR interval (aVR) | 30.09 |
| P-wave Amplitude (V1) | 29.74 |
| PR interval (V1) | 29.37 |
| P-wave Duration (V4) | 29.36 |
| P-wave Duration (V2) | 29.25 |
| PR interval (aVF) | 29.13 |
| P-wave Duration (Lead III) | 29.07 |
| P-wave Duration (aVL) | 29.05 |
| P-wave Duration (V6) | 29.04 |
| PR interval (V2) | 29.03 |
| P-wave Duration (V5) | 28.88 |
| P-wave Amplitude (V2) | 28.73 |
| PR interval (aVL) | 28.66 |
| PR interval (Lead III) | 28.44 |
| P-wave Duration (aVF) | 27.71 |

VCG, vectorcardiographic. QTc, corrected QT interval. Tpec, corrected T-peak to T-end interval. TMV, t-wave's morphological variations index.

**Supplementary Table 4. SVM-ECOC model's performance**

| **Training Set** | | | | | | | |
| --- | --- | --- | --- | --- | --- | --- | --- |
| **Phenotype** | **TP** | **FP** | **FN** | **TN** | **Sensitivity** | **Specificity** | **Precision** |
| Deep S-wave | 13702 | 1412 | 1274 | 26921 | 91.5% | 95.0% | 90.7% |
| Ventricular heterogeneity | 4493 | 665 | 1035 | 37116 | 81.3% | 98.3% | 87.1% |
| Prominent T-wave | 20750 | 1354 | 1053 | 20152 | 95.2% | 93.7% | 93.9% |
| Wide QRS | 864 | 69 | 138 | 42238 | 86.2% | 99.8% | 92.6% |
| **Test set** | | | | | | | |
| **Phenotype** | **TP** | **FP** | **FN** | **TN** | **Sensitivity** | **Specificity** | **Precision** |
| Deep S-wave | 3388 | 370 | 356 | 6714 | 90.5% | 94.8% | 90.2% |
| Ventricular heterogeneity | 1119 | 178 | 263 | 9268 | 80.9% | 98.1% | 86.3% |
| Prominent T-wave | 5186 | 364 | 265 | 5013 | 95.1% | 93.2% | 93.4% |
| Wide QRS | 201 | 22 | 50 | 10555 | 80.0% | 99.8% | 90.1% |

SVM-ECOC, Error-correcting output codes framework with support vector machines. TP, true [illegible] FP, false positive. FN, false negative. TN, true negative.

| |
| --- |
| **F1 Score** |
| 91.1% |
| 84.1% |
| 94.5% |
| 89.3% |
| **F1 Score** |
| 90.3% |
| 83.5% |
| 94.3% |
| 84.8% |

positive.

**Supplementary Table 5. ECG indices for all individuals and phenotypes in the study population**

| Index | Units | All (N=54,137) | Deep S-wave cluster (N=18,872) | Ventricular heterogeneity cluster (N=6,455) | Prominent T-wave cluster (N=27,654) | Wide-QRS cluster (N=1,156) | P-Value |
|---|---|---|---|---|---|---|---|
| Planarity of the P-wave VCG Loop | - | 0 [0.01] | 0 [0.01] | 0.01 [0.01] | 0 [0.01] | 0.01 [0.01] | **< 0.0001** |
| PR interval (aVF) | ms | 180 [34] | 180 [34] | 178 [36] | 180 [34] | 184 [38] | **< 0.0001** |
| PR interval (aVL) | ms | 176 [40] | 176 [38] | 176 [40] | 176 [40] | 182 [44] | **< 0.0001** |
| PR interval (aVR) | ms | 178 [34] | 182 [34] | 178 [36] | 178 [34] | 186 [38] | **< 0.0001** |
| PR interval (Lead I) | ms | 172 [34] | 172 [34] | 172 [34] | 170 [32] | 174 [38] | **< 0.0001** |
| PR interval (Lead II) | ms | 182 [34] | 182 [36] | 180 [38] | 180 [34] | 186 [38] | **< 0.0001** |
| PR interval (Lead III) | ms | 178 [36] | 178 [36] | 178 [36] | 178 [36] | 186 [40] | **< 0.0001** |
| PR interval (V1) | ms | 170 [38] | 170 [36] | 168 [38] | 170 [36] | 176 [42] | **< 0.0001** |
| PR interval (V2) | ms | 174 [36] | 174 [36] | 170 [38] | 174 [36] | 180 [40] | **< 0.0001** |
| PR interval (V3) | ms | 176 [36] | 176 [34] | 174 [36] | 178 [34] | 182 [40] | **< 0.0001** |
| PR interval (V4) | ms | 180 [34] | 178 [32] | 178 [36] | 182 [34] | 188 [38] | **< 0.0001** |
| PR interval (V5) | ms | 182 [34] | 182 [34] | 180 [36] | 182 [32] | 188 [39.5] | **< 0.0001** |
| PR interval (V6) | ms | 180 [34] | 182 [34] | 178 [34] | 180 [32] | 188 [40] | **< 0.0001** |
| P-wave Amplitude (aVF) | uV | 82.37 [41.88] | 81.81 [40.18] | 77.81 [51.21] | 83.69 [41.55] | 80.18 [38.3] | **< 0.0001** |
| P-wave Amplitude (aVL) | uV | 54.59 [26.66] | 55.43 [26.73] | 59.23 [31.67] | 52.97 [25.38] | 56.64 [27.74] | **< 0.0001** |
| P-wave Amplitude (aVR) | uV | 87.6 [32.61] | 88.14 [31.61] | 82.14 [47.12] | 88.22 [31.18] | 85 [32.21] | **< 0.0001** |
| P-wave Amplitude (Lead I) | uV | 77.24 [29.37] | 78.69 [29.63] | 78.63 [33.74] | 75.96 [28.43] | 75.25 [30.95] | **< 0.0001** |
| P-wave Amplitude (Lead II) | uV | 107.89 [49.63] | 106.75 [48.18] | 104.83 [61.98] | 109.52 [48.59] | 104.42 [48.2] | **< 0.0001** |
| P-wave Amplitude (Lead III) | uV | 74.58 [36.02] | 73.81 [35.53] | 77.74 [37.88] | 74.46 [35.78] | 74.91 [35.32] | **< 0.0001** |
| P-wave Amplitude (V1) | uV | 84.48 [35.83] | 84.13 [35.82] | 87.66 [39.67] | 84.04 [34.95] | 85.1 [35.13] | **< 0.0001** |
| P-wave Amplitude (V2) | uV | 69.89 [36.91] | 69.68 [37.45] | 71.97 [39.32] | 69.66 [35.9] | 69.6 [38.6] | **< 0.0001** |
| P-wave Amplitude (V3) | uV | 78.98 [30.07] | 80.11 [30.73] | 77.43 [34.78] | 78.3 [28.43] | 83.6 [33.11] | **< 0.0001** |
| P-wave Amplitude (V4) | uV | 74.66 [25.88] | 75.52 [25.97] | 72.34 [32.61] | 74.48 [24.57] | 76.91 [27.98] | **< 0.0001** |
| P-wave Amplitude (V5) | uV | 69.93 [24.83] | 71.05 [24.62] | 67.08 [33.38] | 69.71 [23.61] | 69.85 [25.32] | **< 0.0001** |
| P-wave Amplitude (V6) | uV | 65.71 [24.24] | 66.56 [23.88] | 62.64 [33.63] | 65.67 [23.15] | 64.54 [24.22] | **< 0.0001** |
| P-wave Duration (aVF) | ms | 104 [18] | 104 [18] | 104 [20] | 104 [18] | 106 [22] | **< 0.0001** |
| P-wave Duration (aVL) | ms | 102 [38] | 102 [38] | 102 [36] | 102 [36] | 108 [38] | **< 0.0001** |
| P-wave Duration (aVR) | ms | 108 [16] | 108 [14] | 108 [20] | 108 [16] | 112 [18] | **< 0.0001** |
| P-wave Duration (Lead I) | ms | 102 [18] | 102 [18] | 102 [22] | 102 [16] | 104 [20] | **< 0.0001** |
| P-wave Duration (Lead II) | ms | 106 [16] | 108 [16] | 106 [18] | 106 [14] | 112 [18] | **< 0.0001** |
| P-wave Duration (Lead III) | ms | 100 [26] | 100 [26] | 100 [26] | 100 [26] | 102 [30] | **< 0.0001** |
| P-wave Duration (V1) | ms | 94 [40] | 94 [38] | 94 [40] | 92 [38] | 98 [40] | **< 0.0001** |
| P-wave Duration (V2) | ms | 90 [32] | 90 [32] | 90 [36] | 88 [30] | 92 [36] | **< 0.0001** |
| P-wave Duration (V3) | ms | 94 [20] | 94 [22] | 94 [24] | 96 [22] | 94 [24] | **< 0.0001** |
| P-wave Duration (V4) | ms | 102 [20] | 102 [20] | 102 [22] | 104 [18] | 102 [24] | **< 0.0001** |
| P-wave Duration (V5) | ms | 106 [18] | 106 [16] | 106 [20] | 106 [18] | 108 [20] | **< 0.0001** |
| P-wave Duration (V6) | ms | 108 [16] | 108 [16] | 108 [18] | 108 [16] | 112 [20] | **< 0.0001** |
| P-wave Hermite Base 1 (aVF) | - | 3.81 [1.05] | 3.8 [1.04] | 3.71 [1.25] | 3.83 [1.02] | 3.82 [1.1] | **< 0.0001** |
| P-wave Hermite Base 1 (aVL) | - | 1.41 [5.57] | 1.74 [5.49] | -1.18 [5.67] | 1.33 [5.54] | 1.58 [5.09] | **< 0.0001** |
| P-wave Hermite Base 1 (aVR) | - | -4.05 [0.73] | -4.09 [0.68] | -3.8 [2.79] | -4.06 [0.69] | -4.11 [0.82] | **< 0.0001** |
| P-wave Hermite Base 1 (Lead I) | - | 3.63 [0.95] | 3.68 [0.89] | 3.3 [3.69] | 3.65 [0.89] | 3.56 [1.08] | **< 0.0001** |
| P-wave Hermite Base 1 (Lead II) | - | 4.02 [0.83] | 4.04 [0.79] | 3.84 [1.41] | 4.04 [0.78] | 4.09 [0.92] | **< 0.0001** |
| P-wave Hermite Base 1 (Lead III) | - | 3.31 [1.8] | 3.27 [1.95] | 3.33 [1.78] | 3.33 [1.7] | 3.32 [1.8] | **< 0.0001** |
| P-wave Hermite Base 1 (V1) | - | -1.36 [5.82] | -1.74 [5.86] | -1.62 [5.78] | -0.99 [5.78] | -1.56 [5.85] | **< 0.0001** |
| P-wave Hermite Base 1 (V2) | - | 2.69 [4.46] | 2.64 [4.8] | 2.49 [4.96] | 2.76 [3.96] | 2.52 [4.67] | **< 0.0001** |
| P-wave Hermite Base 1 (V3) | - | 3.54 [0.84] | 3.54 [0.81] | 3.41 [0.93] | 3.58 [0.85] | 3.46 [0.77] | **< 0.0001** |
| P-wave Hermite Base 1 (V4) | - | 3.84 [0.8] | 3.84 [0.78] | 3.73 [0.88] | 3.87 [0.8] | 3.78 [0.8] | **< 0.0001** |
| P-wave Hermite Base 1 (V5) | - | 3.98 [0.79] | 3.98 [0.78] | 3.88 [0.9] | 4 [0.78] | 3.94 [0.79] | **< 0.0001** |
| P-wave Hermite Base 1 (V6) | - | 4.03 [0.75] | 4.04 [0.74] | 3.94 [0.87] | 4.04 [0.74] | 4.04 [0.8] | **< 0.0001** |
| P-wave Hermite Base 2 (aVF) | - | 0.16 [0.35] | 0.15 [0.34] | 0.15 [0.38] | 0.17 [0.35] | 0.19 [0.41] | **< 0.0001** |
| P-wave Hermite Base 2 (aVL) | - | 0.19 [0.65] | 0.21 [0.63] | 0.12 [0.66] | 0.19 [0.65] | 0.21 [0.75] | **< 0.0001** |
| P-wave Hermite Base 2 (aVR) | - | -0.13 [0.31] | -0.13 [0.29] | -0.1 [0.37] | -0.13 [0.3] | -0.13 [0.33] | **< 0.0001** |
| P-wave Hermite Base 2 (Lead I) | - | 0.12 [0.37] | 0.13 [0.36] | 0.08 [0.43] | 0.12 [0.36] | 0.09 [0.39] | **< 0.0001** |
| P-wave Hermite Base 2 (Lead II) | - | 0.16 [0.31] | 0.15 [0.3] | 0.16 [0.34] | 0.16 [0.31] | 0.17 [0.35] | 0.15 |
| P-wave Hermite Base 2 (Lead III) | - | 0.11 [0.49] | 0.09 [0.51] | 0.11 [0.48] | 0.12 [0.48] | 0.13 [0.5] | **< 0.0001** |
| P-wave Hermite Base 2 (V1) | - | -0.39 [0.73] | -0.4 [0.68] | -0.4 [0.7] | -0.39 [0.77] | -0.38 [0.7] | **< 0.0001** |
| P-wave Hermite Base 2 (V2) | - | -0.03 [0.66] | -0.05 [0.67] | -0.1 [0.71] | 0 [0.63] | -0.1 [0.7] | **< 0.0001** |
| P-wave Hermite Base 2 (V3) | - | 0.18 [0.3] | 0.17 [0.3] | 0.16 [0.32] | 0.2 [0.29] | 0.16 [0.3] | **< 0.0001** |
| P-wave Hermite Base 2 (V4) | - | 0.19 [0.29] | 0.19 [0.28] | 0.18 [0.31] | 0.2 [0.29] | 0.18 [0.29] | **< 0.0001** |
| P-wave Hermite Base 2 (V5) | - | 0.17 [0.3] | 0.18 [0.29] | 0.17 [0.33] | 0.17 [0.3] | 0.19 [0.33] | 0.41 |
| P-wave Hermite Base 2 (V6) | - | 0.15 [0.31] | 0.16 [0.29] | 0.15 [0.33] | 0.15 [0.31] | 0.16 [0.34] | 0.24 |
| P-wave Hermite Error (aVF) | - | 0.05 [0.03] | 0.06 [0.03] | 0.06 [0.03] | 0.05 [0.03] | 0.06 [0.03] | **< 0.0001** |
| P-wave Hermite Error (aVL) | - | 0.08 [0.04] | 0.08 [0.04] | 0.08 [0.04] | 0.08 [0.03] | 0.08 [0.04] | **< 0.0001** |
| P-wave Hermite Error (aVR) | - | 0.06 [0.02] | 0.05 [0.02] | 0.06 [0.03] | 0.05 [0.02] | 0.06 [0.03] | **< 0.0001** |
| P-wave Hermite Error (Lead I) | - | 0.06 [0.03] | 0.06 [0.03] | 0.07 [0.03] | 0.06 [0.03] | 0.07 [0.03] | **< 0.0001** |
| P-wave Hermite Error (Lead II) | - | 0.05 [0.02] | 0.05 [0.02] | 0.06 [0.04] | 0.05 [0.02] | 0.06 [0.03] | **< 0.0001** |
| P-wave Hermite Error (Lead III) | - | 0.07 [0.04] | 0.07 [0.04] | 0.07 [0.04] | 0.06 [0.04] | 0.07 [0.04] | **< 0.0001** |
| P-wave Hermite Error (V1) | - | 0.06 [0.04] | 0.06 [0.04] | 0.07 [0.04] | 0.06 [0.04] | 0.07 [0.04] | **< 0.0001** |
| P-wave Hermite Error (V2) | - | 0.06 [0.04] | 0.06 [0.04] | 0.06 [0.04] | 0.06 [0.04] | 0.07 [0.04] | **< 0.0001** |
| P-wave Hermite Error (V3) | - | 0.05 [0.03] | 0.05 [0.03] | 0.05 [0.03] | 0.05 [0.03] | 0.05 [0.03] | **< 0.0001** |
| P-wave Hermite Error (V4) | - | 0.05 [0.02] | 0.05 [0.02] | 0.05 [0.03] | 0.05 [0.02] | 0.05 [0.02] | **< 0.0001** |
| P-wave Hermite Error (V5) | - | 0.05 [0.02] | 0.05 [0.02] | 0.05 [0.03] | 0.05 [0.02] | 0.05 [0.03] | **< 0.0001** |
| P-wave Hermite Error (V6) | - | 0.05 [0.02] | 0.05 [0.02] | 0.05 [0.03] | 0.05 [0.02] | 0.06 [0.03] | **< 0.0001** |
| P-wave Hermite Width (aVF) | ms | 22.36 [6.6] | 22.4 [6.58] | 22.44 [7.05] | 22.31 [6.46] | 23.09 [7.85] | **< 0.0001** |
| P-wave Hermite Width (aVL) | ms | 18.34 [9.7] | 18.22 [9.5] | 19.29 [9.7] | 18.24 [9.7] | 17.78 [10.34] | **< 0.0001** |
| P-wave Hermite Width (aVR) | ms | 24.68 [6.43] | 24.88 [6.32] | 24.23 [7.67] | 24.57 [6.23] | 26.19 [6.9] | **< 0.0001** |
| P-wave Hermite Width (Lead I) | ms | 22.31 [8.46] | 22.53 [8.5] | 22.32 [9.19] | 22.15 [8.24] | 22.31 [9.03] | **< 0.0001** |
| P-wave Hermite Width (Lead II) | ms | 23.7 [6.09] | 23.7 [5.97] | 24.02 [6.73] | 23.6 [6.01] | 25.14 [7.2] | **< 0.0001** |
| P-wave Hermite Width (Lead III) | ms | 20.56 [7.32] | 20.44 [7.35] | 21.01 [7.54] | 20.56 [7.21] | 20.8 [8.05] | **< 0.0001** |

| | | | | | | | |
|---|---|---|---|---|---|---|---|
| P-wave Hermite Width (V1) | ms | 17.1 [5.72] | 17.36 [5.77] | 17.4 [5.99] | 16.82 [5.56] | 17.58 [6.25] | **< 0.0001** |
| P-wave Hermite Width (V2) | ms | 16.2 [6.45] | 16.31 [6.4] | 16.55 [6.68] | 16.03 [6.36] | 16.94 [7.29] | **< 0.0001** |
| P-wave Hermite Width (V3) | ms | 18.69 [7.16] | 18.53 [6.79] | 18.3 [7.27] | 18.89 [7.39] | 18.58 [6.93] | **< 0.0001** |
| P-wave Hermite Width (V4) | ms | 21.75 [7.87] | 21.38 [7.56] | 21.48 [8.29] | 22.09 [7.9] | 21.85 [8.34] | **< 0.0001** |
| P-wave Hermite Width (V5) | ms | 23.62 [7.61] | 23.27 [7.47] | 23.56 [8.28] | 23.84 [7.44] | 24.35 [8.84] | **< 0.0001** |
| P-wave Hermite Width (V6) | ms | 24.55 [7.13] | 24.32 [6.98] | 24.62 [7.79] | 24.63 [7.01] | 25.69 [8.29] | **< 0.0001** |
| QRS Amplitude (aVF) | uV | 542.94 [396.66] | 497.47 [346.65] | 516.78 [434.77] | 584.55 [415.95] | 502.96 [405.32] | **< 0.0001** |
| QRS Amplitude (aVL) | uV | 529.62 [394.11] | 607.62 [429.63] | 572.29 [412.69] | 469.33 [345.15] | 689.82 [462.21] | **< 0.0001** |
| QRS Amplitude (aVR) | uV | 760.96 [284.5] | 708.36 [252.14] | 699.14 [398.65] | 812.79 [271.33] | 686.87 [285.92] | **< 0.0001** |
| QRS Amplitude (Lead I) | uV | 784.72 [393.7] | 802.82 [401.01] | 763.1 [439.63] | 773.71 [380.12] | 850.89 [391.86] | **< 0.0001** |
| QRS Amplitude (Lead II) | uV | 803.89 [411.51] | 712.47 [343.63] | 768.86 [480.77] | 890.79 [414.38] | 673.24 [364.12] | **< 0.0001** |
| QRS Amplitude (Lead III) | uV | 539.36 [387.49] | 572.69 [410.2] | 588.01 [417.89] | 502.16 [358.4] | 635.21 [538.06] | **< 0.0001** |
| QRS Amplitude (V1) | uV | 910.16 [489.38] | 781.48 [431.94] | 1015.95 [599.81] | 981.36 [470.15] | 906.91 [454.56] | **< 0.0001** |
| QRS Amplitude (V2) | uV | 1202.8 [762.48] | 1082.96 [743.85] | 1328.09 [853.45] | 1269.95 [735.68] | 816.7 [563.53] | **< 0.0001** |
| QRS Amplitude (V3) | uV | 1401.29 [739.22] | 1403.32 [722.49] | 1476.76 [809.09] | 1397.62 [732.06] | 1054.19 [610.76] | **< 0.0001** |
| QRS Amplitude (V4) | uV | 1525.99 [758.12] | 1490.43 [726.38] | 1489.56 [828.5] | 1565.26 [756.55] | 1302.14 [741.19] | **< 0.0001** |
| QRS Amplitude (V5) | uV | 1464.95 [710.36] | 1424.26 [687.7] | 1416.47 [768.53] | 1506.06 [705.58] | 1402.12 [719.02] | **< 0.0001** |
| QRS Amplitude (V6) | uV | 1183.39 [579.85] | 1131.01 [565.92] | 1124.43 [629.59] | 1233.09 [568.16] | 1162.66 [582.05] | **< 0.0001** |
| QRS duration (aVF) | ms | 88 [26] | 94 [24] | 92 [28] | 84 [24] | 114 [48] | **< 0.0001** |
| QRS duration (aVL) | ms | 86 [26] | 88 [24] | 88 [28] | 84 [22] | 142 [32] | **< 0.0001** |
| QRS duration (aVR) | ms | 78 [20] | 82 [24] | 82 [24] | 74 [14] | 138 [30] | **< 0.0001** |
| QRS duration (Lead I) | ms | 78 [22] | 80 [22] | 82 [28] | 74 [18] | 144 [26] | **< 0.0001** |
| QRS duration (Lead II) | ms | 80 [24] | 88 [24] | 84 [28] | 76 [22] | 126 [50] | **< 0.0001** |
| QRS duration (Lead III) | ms | 90 [24] | 92 [22] | 92 [26] | 88 [24] | 128 [46] | **< 0.0001** |
| QRS duration (V1) | ms | 94 [22] | 96 [22] | 96 [22] | 92 [18] | 148 [28] | **< 0.0001** |
| QRS duration (V2) | ms | 96 [20] | 98 [20] | 96 [22] | 94 [18] | 134 [32] | **< 0.0001** |
| QRS duration (V3) | ms | 94 [20] | 98 [16] | 96 [20] | 90 [18] | 124 [48] | **< 0.0001** |
| QRS duration (V4) | ms | 86 [20] | 94 [16] | 90 [22] | 80 [18] | 88 [42] | **< 0.0001** |
| QRS duration (V5) | ms | 80 [22] | 88 [18] | 84 [22] | 74 [18] | 80 [38] | **< 0.0001** |
| QRS duration (V6) | ms | 76 [24] | 86 [22] | 78 [24] | 72 [18] | 86 [60] | **< 0.0001** |
| QRS Hermite Base 1 (aVF) | - | 2.13 [2.92] | -0.28 [3.56] | 1.99 [3.75] | 2.57 [0.74] | 0.94 [4.54] | **< 0.0001** |
| QRS Hermite Base 1 (aVL) | - | 2.18 [1.31] | 2.42 [0.72] | 2.02 [3.18] | 1.96 [1.7] | 1.18 [3.46] | **< 0.0001** |
| QRS Hermite Base 1 (aVR) | - | -2.54 [0.58] | -2.25 [0.65] | -2.49 [0.84] | -2.69 [0.34] | -1.37 [1.84] | **< 0.0001** |
| QRS Hermite Base 1 (Lead I) | - | 2.5 [0.57] | 2.46 [0.57] | 2.41 [0.98] | 2.55 [0.48] | 1.28 [1.18] | **< 0.0001** |
| QRS Hermite Base 1 (Lead II) | - | 2.48 [0.87] | 1.83 [1.05] | 2.44 [0.91] | 2.71 [0.42] | 1.5 [3.79] | **< 0.0001** |
| QRS Hermite Base 1 (Lead III) | - | -0.8 [4.36] | -2.05 [1.48] | -0.41 [4.45] | 1.72 [3.89] | -1.08 [4.29] | **< 0.0001** |
| QRS Hermite Base 1 (V1) | - | -2.31 [0.8] | -2.25 [0.85] | -2.44 [0.8] | -2.35 [0.7] | 2.25 [2.13] | **< 0.0001** |
| QRS Hermite Base 1 (V2) | - | -1.79 [1.31] | -1.75 [1.3] | -2.01 [1.23] | -1.8 [1.24] | 2.17 [2.35] | **< 0.0001** |
| QRS Hermite Base 1 (V3) | - | -0.81 [3.31] | -1.36 [2.83] | -1.3 [3.28] | 0.95 [3.26] | 2.33 [1.87] | **< 0.0001** |
| QRS Hermite Base 1 (V4) | - | 1.7 [1.17] | 1.17 [2.54] | 1.45 [2.58] | 2.04 [0.81] | 1.94 [1.32] | **< 0.0001** |
| QRS Hermite Base 1 (V5) | - | 2.12 [0.83] | 1.66 [0.76] | 2.01 [0.88] | 2.4 [0.55] | 1.82 [1.07] | **< 0.0001** |
| QRS Hermite Base 1 (V6) | - | 2.43 [0.66] | 2.01 [0.69] | 2.41 [0.68] | 2.62 [0.37] | 1.81 [1.01] | **< 0.0001** |
| QRS Hermite Base 2 (aVF) | - | 0.16 [0.95] | -0.53 [0.89] | 0.12 [0.95] | 0.36 [0.36] | -0.14 [1.04] | **< 0.0001** |
| QRS Hermite Base 2 (aVL) | - | 0.31 [0.77] | 0.43 [0.38] | 0.22 [0.86] | 0.21 [0.95] | -0.38 [1.05] | **< 0.0001** |
| QRS Hermite Base 2 (aVR) | - | -0.34 [0.31] | -0.18 [0.41] | -0.32 [0.39] | -0.41 [0.22] | 0.47 [0.91] | **< 0.0001** |
| QRS Hermite Base 2 (Lead I) | - | 0.36 [0.33] | 0.36 [0.34] | 0.32 [0.44] | 0.38 [0.28] | -0.58 [0.98] | **< 0.0001** |
| QRS Hermite Base 2 (Lead II) | - | 0.28 [0.5] | -0.13 [0.84] | 0.27 [0.48] | 0.4 [0.24] | -0.29 [1.1] | **< 0.0001** |
| QRS Hermite Base 2 (Lead III) | - | -0.13 [1.02] | -0.49 [0.52] | -0.08 [0.99] | 0.29 [0.89] | 0.21 [1.03] | **< 0.0001** |
| QRS Hermite Base 2 (V1) | - | -0.61 [0.33] | -0.57 [0.37] | -0.58 [0.31] | -0.64 [0.3] | 0.32 [0.76] | **< 0.0001** |
| QRS Hermite Base 2 (V2) | - | -0.74 [0.52] | -0.73 [0.55] | -0.7 [0.49] | -0.76 [0.49] | 0.1 [0.88] | **< 0.0001** |
| QRS Hermite Base 2 (V3) | - | -0.8 [0.76] | -0.92 [0.65] | -0.81 [0.69] | -0.7 [0.85] | 0.07 [0.85] | **< 0.0001** |
| QRS Hermite Base 2 (V4) | - | -0.3 [0.95] | -0.8 [0.91] | -0.47 [0.96] | -0.03 [0.57] | -0.13 [0.91] | **< 0.0001** |
| QRS Hermite Base 2 (V5) | - | 0.07 [0.57] | -0.31 [0.76] | -0.01 [0.62] | 0.23 [0.31] | -0.18 [0.91] | **< 0.0001** |
| QRS Hermite Base 2 (V6) | - | 0.26 [0.39] | 0.01 [0.54] | 0.23 [0.39] | 0.38 [0.23] | -0.19 [0.91] | **< 0.0001** |
| QRS Hermite Base 3 (aVF) | - | -0.32 [1.08] | -0.02 [1.66] | -0.3 [1.24] | -0.37 [0.59] | 0.03 [1.25] | **< 0.0001** |
| QRS Hermite Base 3 (aVL) | - | -0.54 [0.87] | -0.54 [0.58] | -0.4 [1.27] | -0.55 [1.04] | -1.05 [1.81] | **< 0.0001** |
| QRS Hermite Base 3 (aVR) | - | 0.57 [0.55] | 0.84 [0.44] | 0.5 [0.72] | 0.43 [0.39] | 1.28 [1.26] | **< 0.0001** |
| QRS Hermite Base 3 (Lead I) | - | -0.59 [0.52] | -0.67 [0.54] | -0.49 [0.8] | -0.55 [0.45] | -1.44 [1.7] | **< 0.0001** |
| QRS Hermite Base 3 (Lead II) | - | -0.52 [0.66] | -0.85 [0.63] | -0.5 [0.72] | -0.38 [0.44] | -0.52 [1.46] | **< 0.0001** |
| QRS Hermite Base 3 (Lead III) | - | 0.08 [1.34] | 0.52 [1.06] | -0.05 [1.38] | -0.24 [1.27] | 0.56 [1.65] | **< 0.0001** |
| QRS Hermite Base 3 (V1) | - | 0.63 [0.58] | 0.69 [0.68] | 0.55 [0.63] | 0.61 [0.5] | 0.54 [1.7] | **< 0.0001** |
| QRS Hermite Base 3 (V2) | - | 0.76 [0.66] | 0.78 [0.71] | 0.71 [0.68] | 0.77 [0.58] | 0.22 [1.37] | **< 0.0001** |
| QRS Hermite Base 3 (V3) | - | 0.5 [1.84] | 0.74 [1.72] | 0.58 [1.77] | -0.46 [1.84] | 0.04 [1.33] | **< 0.0001** |
| QRS Hermite Base 3 (V4) | - | -0.84 [0.65] | -0.94 [1.81] | -0.87 [1.34] | -0.81 [0.42] | -0.63 [1.13] | **< 0.0001** |
| QRS Hermite Base 3 (V5) | - | -0.82 [0.45] | -1.01 [0.32] | -0.87 [0.47] | -0.7 [0.35] | -0.96 [0.7] | **< 0.0001** |
| QRS Hermite Base 3 (V6) | - | -0.7 [0.47] | -0.93 [0.33] | -0.73 [0.49] | -0.55 [0.36] | -1.07 [0.6] | **< 0.0001** |
| QRS Hermite Base 4 (aVF) | - | -0.13 [0.56] | -0.31 [0.42] | -0.12 [0.56] | 0.01 [0.52] | -0.09 [0.76] | **< 0.0001** |
| QRS Hermite Base 4 (aVL) | - | -0.06 [0.57] | 0.09 [0.53] | -0.06 [0.62] | -0.14 [0.52] | -0.37 [0.53] | **< 0.0001** |
| QRS Hermite Base 4 (aVR) | - | 0.13 [0.38] | 0.33 [0.26] | 0.08 [0.44] | 0 [0.27] | 0.45 [0.31] | **< 0.0001** |
| QRS Hermite Base 4 (Lead I) | - | -0.09 [0.41] | -0.12 [0.44] | -0.06 [0.5] | -0.06 [0.37] | -0.46 [0.32] | **< 0.0001** |
| QRS Hermite Base 4 (Lead II) | - | -0.16 [0.48] | -0.4 [0.27] | -0.14 [0.45] | 0.01 [0.36] | -0.36 [0.55] | **< 0.0001** |
| QRS Hermite Base 4 (Lead III) | - | -0.03 [0.61] | -0.2 [0.51] | -0.03 [0.62] | 0.09 [0.57] | 0.26 [0.8] | **< 0.0001** |
| QRS Hermite Base 4 (V1) | - | -0.24 [0.37] | -0.2 [0.51] | -0.28 [0.38] | -0.26 [0.31] | -0.01 [0.59] | **< 0.0001** |
| QRS Hermite Base 4 (V2) | - | -0.25 [0.37] | -0.24 [0.43] | -0.29 [0.33] | -0.25 [0.34] | -0.22 [1.01] | **< 0.0001** |
| QRS Hermite Base 4 (V3) | - | -0.34 [0.32] | -0.31 [0.31] | -0.35 [0.29] | -0.37 [0.33] | -0.28 [0.78] | **< 0.0001** |
| QRS Hermite Base 4 (V4) | - | -0.42 [0.23] | -0.44 [0.24] | -0.43 [0.22] | -0.41 [0.22] | -0.38 [0.35] | **< 0.0001** |
| QRS Hermite Base 4 (V5) | - | -0.37 [0.25] | -0.46 [0.16] | -0.39 [0.24] | -0.28 [0.26] | -0.4 [0.23] | **< 0.0001** |
| QRS Hermite Base 4 (V6) | - | -0.24 [0.35] | -0.41 [0.19] | -0.26 [0.33] | -0.1 [0.27] | -0.41 [0.23] | **< 0.0001** |
| QRS Hermite Error (aVF) | - | 0.02 [0.02] | 0.02 [0.02] | 0.02 [0.02] | 0.02 [0.02] | 0.04 [0.04] | **< 0.0001** |
| QRS Hermite Error (aVL) | - | 0.02 [0.02] | 0.02 [0.01] | 0.02 [0.02] | 0.02 [0.01] | 0.05 [0.03] | **< 0.0001** |
| QRS Hermite Error (aVR) | - | 0.01 [0.01] | 0.01 [0.01] | 0.02 [0.01] | 0.01 [0.01] | 0.05 [0.02] | **< 0.0001** |
| QRS Hermite Error (Lead I) | - | 0.01 [0.01] | 0.01 [0.01] | 0.01 [0.01] | 0.01 [0.01] | 0.05 [0.02] | **< 0.0001** |
| QRS Hermite Error (Lead II) | - | 0.02 [0.01] | 0.02 [0.01] | 0.02 [0.02] | 0.02 [0.01] | 0.04 [0.03] | **< 0.0001** |

| | | | | | | | |
|---|---|---|---|---|---|---|---|
| QRS Hermite Error (Lead III) | - | 0.02 [0.02] | 0.02 [0.02] | 0.02 [0.02] | 0.02 [0.02] | 0.04 [0.04] | **< 0.0001** |
| QRS Hermite Error (V1) | - | 0.02 [0.01] | 0.02 [0.01] | 0.02 [0.01] | 0.01 [0.01] | 0.05 [0.04] | **< 0.0001** |
| QRS Hermite Error (V2) | - | 0.02 [0.01] | 0.02 [0.01] | 0.02 [0.01] | 0.02 [0.01] | 0.05 [0.04] | **< 0.0001** |
| QRS Hermite Error (V3) | - | 0.02 [0.01] | 0.01 [0.01] | 0.01 [0.01] | 0.02 [0.01] | 0.04 [0.04] | **< 0.0001** |
| QRS Hermite Error (V4) | - | 0.01 [0.01] | 0.01 [0.01] | 0.01 [0.01] | 0.01 [0.01] | 0.03 [0.02] | **< 0.0001** |
| QRS Hermite Error (V5) | - | 0.01 [0.01] | 0.01 [0.01] | 0.01 [0.01] | 0.01 [0.01] | 0.04 [0.02] | **< 0.0001** |
| QRS Hermite Error (V6) | - | 0.01 [0.01] | 0.01 [0.01] | 0.01 [0.01] | 0.01 [0.01] | 0.04 [0.02] | **< 0.0001** |
| QRS Hermite Width (aVF) | ms | 12.67 [3.46] | 13.24 [3.89] | 12.94 [3.73] | 12.26 [2.97] | 14.39 [5.5] | **< 0.0001** |
| QRS Hermite Width (aVL) | ms | 12.6 [2.73] | 12.84 [2.63] | 12.72 [3.18] | 12.33 [2.56] | 19.14 [7.76] | **< 0.0001** |
| QRS Hermite Width (aVR) | ms | 12.33 [2.28] | 13.01 [2.38] | 12.71 [2.8] | 11.82 [1.78] | 19.97 [7.07] | **< 0.0001** |
| QRS Hermite Width (Lead I) | ms | 12.44 [2.14] | 12.71 [2.14] | 12.74 [2.68] | 12.12 [1.88] | 21.25 [6.66] | **< 0.0001** |
| QRS Hermite Width (Lead II) | ms | 12.47 [2.65] | 13.18 [2.91] | 12.78 [2.92] | 11.97 [2.24] | 15.42 [6.92] | **< 0.0001** |
| QRS Hermite Width (Lead III) | ms | 12.63 [3.44] | 13.07 [3.53] | 12.81 [3.75] | 12.23 [3.07] | 16.9 [7.18] | **< 0.0001** |
| QRS Hermite Width (V1) | ms | 13.41 [3.08] | 13.54 [3.45] | 13.65 [3.38] | 13.24 [2.64] | 17.86 [11.39] | **< 0.0001** |
| QRS Hermite Width (V2) | ms | 13.99 [3.13] | 14.14 [3.39] | 14.09 [3.25] | 13.84 [2.82] | 16.51 [8.59] | **< 0.0001** |
| QRS Hermite Width (V3) | ms | 13.95 [2.77] | 14.36 [2.86] | 14.16 [2.99] | 13.63 [2.5] | 15.02 [7.91] | **< 0.0001** |
| QRS Hermite Width (V4) | ms | 13.19 [2.12] | 13.8 [2.18] | 13.56 [2.41] | 12.75 [1.81] | 13.68 [4.12] | **< 0.0001** |
| QRS Hermite Width (V5) | ms | 12.82 [1.96] | 13.54 [1.93] | 13.22 [2.16] | 12.28 [1.6] | 14.17 [3.37] | **< 0.0001** |
| QRS Hermite Width (V6) | ms | 12.55 [2.01] | 13.32 [1.97] | 12.89 [2.24] | 11.97 [1.58] | 15.26 [4.21] | **< 0.0001** |
| QRS-T angle | degrees | 25.67 [25.96] | 26.4 [26.84] | 45.48 [60.58] | 22.88 [21.33] | 27.25 [30.3] | **< 0.0001** |
| QT dispersion | ms | 50 [42] | 52 [46] | 64 [58] | 48 [34] | 62 [34] | **< 0.0001** |
| QTc interval (aVF) | ms | 404.15 [35.43] | 408.24 [35.85] | 415.31 [45.8] | 398.92 [31.44] | 426.81 [43.28] | **< 0.0001** |
| QTc interval (aVL) | ms | 394.47 [36.64] | 396.28 [33.57] | 407.96 [45.78] | 390.35 [35.02] | 405.59 [36.06] | **< 0.0001** |
| QTc interval (aVR) | ms | 398.29 [31.85] | 397.64 [30.39] | 416.69 [42.76] | 395.45 [29.29] | 412.29 [36.32] | **< 0.0001** |
| QTc interval (Lead I) | ms | 396 [31.41] | 397.46 [29.68] | 412.64 [43.57] | 391.99 [28.66] | 411.72 [34.25] | **< 0.0001** |
| QTc interval (Lead II) | ms | 398.75 [31.94] | 400.4 [30.15] | 417.6 [42.96] | 394.16 [29.06] | 419.99 [38.42] | **< 0.0001** |
| QTc interval (Lead III) | ms | 400.17 [40.5] | 401.29 [41.83] | 408.24 [46.72] | 397.51 [38.04] | 409.74 [46.03] | **< 0.0001** |
| QTc interval (V1) | ms | 398.82 [37.17] | 401.16 [35.68] | 407.15 [43.95] | 395.02 [36.24] | 409.54 [36.98] | **< 0.0001** |
| QTc interval (V2) | ms | 393.65 [35.19] | 395.67 [35.25] | 404 [39.87] | 389.62 [32.11] | 420.67 [44.62] | **< 0.0001** |
| QTc interval (V3) | ms | 399.24 [32.66] | 402.64 [32.44] | 410.96 [39.49] | 394.41 [29.11] | 424.7 [42.93] | **< 0.0001** |
| QTc interval (V4) | ms | 397.28 [31.71] | 402.22 [30.5] | 412.66 [42.56] | 391.12 [27.32] | 423.31 [41.36] | **< 0.0001** |
| QTc interval (V5) | ms | 395.8 [31.47] | 399.42 [29.94] | 411.98 [43.68] | 390.27 [28.11] | 416.48 [37.09] | **< 0.0001** |
| QTc interval (V6) | ms | 396.68 [31.49] | 398.42 [30.04] | 413.05 [42.29] | 392.29 [28.65] | 413.31 [37.99] | **< 0.0001** |
| Ratio T-wave vs QRS Amplitude (aVF) | uV | 0.28 [0.2] | 0.26 [0.21] | 0.19 [0.16] | 0.31 [0.2] | 0.26 [0.22] | **< 0.0001** |
| Ratio T-wave vs QRS Amplitude (aVL) | uV | 0.19 [0.15] | 0.19 [0.14] | 0.17 [0.15] | 0.2 [0.16] | 0.24 [0.16] | **< 0.0001** |
| Ratio T-wave vs QRS Amplitude (aVR) | uV | 0.29 [0.14] | 0.31 [0.14] | 0.18 [0.12] | 0.3 [0.13] | 0.36 [0.18] | **< 0.0001** |
| Ratio T-wave vs QRS Amplitude (Lead I) | uV | 0.27 [0.15] | 0.27 [0.14] | 0.17 [0.13] | 0.28 [0.15] | 0.32 [0.14] | **< 0.0001** |
| Ratio T-wave vs QRS Amplitude (Lead II) | uV | 0.3 [0.16] | 0.31 [0.17] | 0.2 [0.15] | 0.32 [0.15] | 0.35 [0.2] | **< 0.0001** |
| Ratio T-wave vs QRS Amplitude (Lead III) | uV | 0.19 [0.17] | 0.16 [0.15] | 0.18 [0.15] | 0.22 [0.18] | 0.19 [0.16] | **< 0.0001** |
| Ratio T-wave vs QRS Amplitude (V1) | uV | 0.16 [0.12] | 0.17 [0.14] | 0.14 [0.11] | 0.15 [0.11] | 0.27 [0.15] | **< 0.0001** |
| Ratio T-wave vs QRS Amplitude (V2) | uV | 0.22 [0.18] | 0.21 [0.17] | 0.18 [0.15] | 0.24 [0.18] | 0.25 [0.18] | **< 0.0001** |
| Ratio T-wave vs QRS Amplitude (V3) | uV | 0.24 [0.18] | 0.21 [0.15] | 0.17 [0.15] | 0.28 [0.18] | 0.24 [0.17] | **< 0.0001** |
| Ratio T-wave vs QRS Amplitude (V4) | uV | 0.23 [0.14] | 0.21 [0.13] | 0.14 [0.13] | 0.26 [0.13] | 0.23 [0.15] | **< 0.0001** |
| Ratio T-wave vs QRS Amplitude (V5) | uV | 0.22 [0.13] | 0.21 [0.11] | 0.13 [0.11] | 0.25 [0.12] | 0.25 [0.15] | **< 0.0001** |
| Ratio T-wave vs QRS Amplitude (V6) | uV | 0.23 [0.13] | 0.22 [0.12] | 0.14 [0.12] | 0.25 [0.12] | 0.28 [0.15] | **< 0.0001** |
| Roundness of the P-wave Vectorcardiographic Loop | - | 0.05 [0.06] | 0.05 [0.06] | 0.07 [0.09] | 0.05 [0.05] | 0.06 [0.08] | **< 0.0001** |
| RR interval | ms | 1036 [208] | 1034 [202] | 998 [232] | 1046 [200] | 1012 [209] | **< 0.0001** |
| ST-segment Amplitude (aVF) | uV | 12.31 [31.28] | 14.11 [28.92] | -0.5 [32.56] | 13.97 [31.17] | 16.1 [42.07] | **< 0.0001** |
| ST-segment Amplitude (aVL) | uV | 0.02 [21.06] | 0.04 [20.49] | -5.85 [27.33] | 0.64 [19.6] | 13.79 [37.02] | **< 0.0001** |
| ST-segment Amplitude (aVR) | uV | -11.89 [31.94] | -13.98 [28.85] | 7.98 [31.09] | -14.14 [30.04] | -33.07 [49.83] | **< 0.0001** |
| ST-segment Amplitude (Lead I) | uV | 7.25 [27.86] | 8.5 [25.82] | -10.55 [33.74] | 8.8 [25.31] | 36.39 [42.45] | **< 0.0001** |
| ST-segment Amplitude (Lead II) | uV | 16.2 [38.88] | 18.68 [35.34] | -4.22 [40.66] | 18.78 [38.45] | 25.44 [56.06] | **< 0.0001** |
| ST-segment Amplitude (Lead III) | uV | 7.93 [30.04] | 8.59 [28.26] | 2.95 [35.8] | 8.55 [29.49] | 7.74 [47.74] | **< 0.0001** |
| ST-segment Amplitude (V1) | uV | 39.77 [43.95] | 33.58 [39.74] | 46.66 [50.34] | 44.19 [42.9] | -21.94 [55.02] | **< 0.0001** |
| ST-segment Amplitude (V2) | uV | 68.47 [67.87] | 60.23 [61.26] | 65.27 [72.72] | 77.12 [68.73] | 17.01 [63.52] | **< 0.0001** |
| ST-segment Amplitude (V3) | uV | 64.08 [73.23] | 62.46 [68.16] | 52.49 [82.91] | 69.08 [73.7] | 14.02 [77.51] | **< 0.0001** |
| ST-segment Amplitude (V4) | uV | 36.75 [58.15] | 39.32 [55.2] | 18.39 [64.19] | 39.55 [57.02] | -9.2 [93.56] | **< 0.0001** |
| ST-segment Amplitude (V5) | uV | 19.31 [45.15] | 22.91 [42.69] | -0.43 [49.12] | 21.79 [43.65] | -34.47 [103.58] | **< 0.0001** |
| ST-segment Amplitude (V6) | uV | 10.45 [37] | 13.14 [34.43] | -9.01 [41.38] | 12.94 [34.81] | -21.88 [119.31] | **< 0.0001** |
| ST-segment area (aVF) | $uV^2$ | 20.61 [14.75] | 20.76 [14.22] | 19.31 [15.37] | 20.49 [14.4] | 38.46 [62.06] | **< 0.0001** |
| ST-segment area (aVL) | $uV^2$ | 20.81 [15.97] | 20.68 [16.31] | 21.45 [16.89] | 20.38 [15.07] | 36.55 [37.42] | **< 0.0001** |
| ST-segment area (aVR) | $uV^2$ | 25.1 [18.05] | 26 [18.26] | 22.24 [18.86] | 24.67 [16.74] | 49.31 [48.56] | **< 0.0001** |
| ST-segment area (Lead I) | $uV^2$ | 27.09 [20.17] | 27.61 [20.42] | 26.08 [20.41] | 26.45 [18.98] | 50.57 [41.69] | **< 0.0001** |
| ST-segment area (Lead II) | $uV^2$ | 27.18 [19.71] | 27.68 [19.47] | 24.14 [19.14] | 27.13 [18.97] | 51.2 [70.02] | **< 0.0001** |
| ST-segment area (Lead III) | $uV^2$ | 21.44 [16.24] | 21.35 [16.14] | 22.59 [17.38] | 20.91 [15.41] | 35.06 [57.31] | **< 0.0001** |
| ST-segment area (V1) | $uV^2$ | 24.58 [21.37] | 21.92 [18.41] | 27.32 [25.27] | 25.4 [21.31] | 49.13 [39.35] | **< 0.0001** |
| ST-segment area (V2) | $uV^2$ | 41.09 [41.78] | 34.71 [36.73] | 42.13 [44.09] | 45.48 [43.36] | 36.79 [46.23] | **< 0.0001** |
| ST-segment area (V3) | $uV^2$ | 48.03 [44.37] | 46.5 [41.29] | 44.87 [44.84] | 49.78 [45.21] | 51.36 [89.45] | **< 0.0001** |
| ST-segment area (V4) | $uV^2$ | 39.23 [36.12] | 41.33 [35.77] | 34.17 [33.3] | 38.17 [34.36] | 146.17 [233.53] | **< 0.0001** |
| ST-segment area (V5) | $uV^2$ | 31.72 [27.69] | 34.37 [28.75] | 26.62 [24.48] | 30.3 [25.21] | 213.98 [249.59] | **< 0.0001** |
| ST-segment area (V6) | $uV^2$ | 24.84 [20.16] | 27.06 [21.99] | 21.84 [17.9] | 23.57 [17.58] | 173.07 [248.61] | **< 0.0001** |
| TMV index (aVF) | - | 2.24 [2.05] | 2.44 [2.21] | 4.2 [3.8] | 1.9 [1.38] | 3.35 [3.16] | **< 0.0001** |
| TMV index (aVL) | - | 2.75 [2.35] | 2.45 [2.02] | 3.67 [2.99] | 2.83 [2.35] | 2.36 [1.61] | **< 0.0001** |
| TMV index (aVR) | - | 1.53 [1.11] | 1.45 [0.96] | 3.68 [3.03] | 1.41 [0.85] | 1.57 [1.01] | **< 0.0001** |
| TMV index (Lead I) | - | 1.58 [1.17] | 1.5 [1.05] | 3.56 [3.29] | 1.47 [0.96] | 1.59 [1.03] | **< 0.0001** |
| TMV index (Lead II) | - | 1.73 [1.28] | 1.68 [1.18] | 4 [3.03] | 1.57 [0.95] | 1.98 [1.73] | **< 0.0001** |
| TMV index (Lead III) | - | 2.97 [2.63] | 3.1 [2.59] | 3.49 [3.1] | 2.73 [2.52] | 3.3 [2.62] | **< 0.0001** |
| TMV index (V1) | - | 3.56 [3.5] | 3.35 [3.48] | 4.23 [3.96] | 3.59 [3.45] | 2.83 [2.14] | **< 0.0001** |
| TMV index (V2) | - | 2.57 [2.39] | 2.66 [2.59] | 3.12 [3] | 2.37 [1.99] | 4.45 [4.52] | **< 0.0001** |
| TMV index (V3) | - | 2.22 [1.85] | 2.28 [2.02] | 3.34 [3.5] | 2.01 [1.37] | 4.56 [4.58] | **< 0.0001** |
| TMV index (V4) | - | 1.89 [1.45] | 1.87 [1.48] | 3.7 [3.81] | 1.71 [1.1] | 3.18 [3.27] | **< 0.0001** |
| TMV index (V5) | - | 1.69 [1.3] | 1.64 [1.27] | 3.74 [3.66] | 1.57 [1.01] | 2.4 [2.51] | **< 0.0001** |
| TMV index (V6) | - | 1.6 [1.2] | 1.54 [1.14] | 3.62 [3.42] | 1.48 [0.93] | 2.01 [1.99] | **< 0.0001** |

| | | | | | | | |
|---|---|---|---|---|---|---|---|
| TMV index for Tpe (aVF) | - | 1.99 [1.96] | 2.05 [2.18] | 2.89 [2.68] | 1.8 [1.68] | 2.27 [2.39] | **< 0.0001** |
| TMV index for Tpe (aVL) | - | 2.56 [2.49] | 2.35 [2.3] | 3.17 [3.04] | 2.6 [2.49] | 2.02 [2.19] | **< 0.0001** |
| TMV index for Tpe (aVR) | - | 1.56 [1.56] | 1.45 [1.46] | 2.69 [2.65] | 1.48 [1.39] | 1.37 [1.41] | **< 0.0001** |
| TMV index for Tpe (Lead I) | - | 1.63 [1.62] | 1.55 [1.51] | 2.62 [2.56] | 1.54 [1.48] | 1.39 [1.45] | **< 0.0001** |
| TMV index for Tpe (Lead II) | - | 1.58 [1.52] | 1.47 [1.47] | 2.53 [2.24] | 1.48 [1.39] | 1.51 [1.61] | **< 0.0001** |
| TMV index for Tpe (Lead III) | - | 2.47 [2.51] | 2.71 [2.66] | 2.78 [2.66] | 2.25 [2.31] | 2.69 [2.88] | **< 0.0001** |
| TMV index for Tpe (V1) | - | 3.11 [3.37] | 3.05 [3.29] | 3.42 [3.74] | 3.12 [3.36] | 2.34 [2.35] | **< 0.0001** |
| TMV index for Tpe (V2) | - | 1.89 [2.16] | 1.98 [2.3] | 2.26 [2.59] | 1.73 [1.91] | 2.79 [2.89] | **< 0.0001** |
| TMV index for Tpe (V3) | - | 1.74 [1.91] | 1.74 [2.01] | 2.34 [2.66] | 1.62 [1.69] | 2.51 [2.82] | **< 0.0001** |
| TMV index for Tpe (V4) | - | 1.67 [1.64] | 1.56 [1.62] | 2.52 [2.6] | 1.61 [1.48] | 1.83 [1.97] | **< 0.0001** |
| TMV index for Tpe (V5) | - | 1.6 [1.53] | 1.44 [1.48] | 2.44 [2.38] | 1.57 [1.39] | 1.4 [1.44] | **< 0.0001** |
| TMV index for Tpe (V6) | - | 1.5 [1.41] | 1.37 [1.38] | 2.21 [2.2] | 1.48 [1.29] | 1.25 [1.28] | **< 0.0001** |
| Tpec interval (aVF) | ms | 79.16 [13.9] | 82.4 [16.73] | 79.37 [21.88] | 77.41 [10.57] | 86.8 [22.84] | **< 0.0001** |
| Tpec interval (aVL) | ms | 75.34 [17] | 74.6 [14.9] | 80.45 [23.56] | 74.82 [16.93] | 79.18 [17.7] | **< 0.0001** |
| Tpec interval (aVR) | ms | 78.89 [10.47] | 80.5 [10.63] | 81.48 [20.54] | 77.42 [8.83] | 87.07 [14.61] | **< 0.0001** |
| Tpec interval (Lead I) | ms | 77.92 [11.47] | 78.47 [11.2] | 81.48 [21.06] | 76.93 [10.04] | 83.89 [15.17] | **< 0.0001** |
| Tpec interval (Lead II) | ms | 79.66 [11.17] | 82.25 [11.68] | 80.97 [19.92] | 77.78 [8.89] | 88.7 [15.58] | **< 0.0001** |
| Tpec interval (Lead III) | ms | 75.77 [19.35] | 76.27 [22.9] | 78.57 [23.71] | 74.99 [16.24] | 78.61 [26.63] | **< 0.0001** |
| Tpec interval (V1) | ms | 76.91 [19.22] | 77.07 [18.05] | 82.43 [23.88] | 75.65 [18.53] | 79.8 [18.17] | **< 0.0001** |
| Tpec interval (V2) | ms | 85.38 [16.58] | 85.96 [17.38] | 91.15 [22.8] | 84.34 [14.2] | 79.09 [22.34] | **< 0.0001** |
| Tpec interval (V3) | ms | 85.24 [14.86] | 87.4 [15.82] | 91.76 [24.32] | 83.37 [11.89] | 81.32 [21.4] | **< 0.0001** |
| Tpec interval (V4) | ms | 82.51 [13.42] | 85.5 [14.16] | 88.77 [25.55] | 80.1 [10.22] | 86.93 [19.19] | **< 0.0001** |
| Tpec interval (V5) | ms | 80.2 [12.15] | 83.25 [12.89] | 83.58 [23.46] | 77.99 [9.43] | 87.86 [17.33] | **< 0.0001** |
| Tpec interval (V6) | ms | 78.64 [11.22] | 81.34 [11.8] | 81.22 [19.56] | 76.63 [8.87] | 87.01 [15.6] | **< 0.0001** |
| T-wave Amplitude (aVF) | uV | 146.71 [107.77] | 125.01 [89.19] | 96.74 [76.39] | 177.28 [108.61] | 120.98 [92.18] | **< 0.0001** |
| T-wave Amplitude (aVL) | uV | 97.22 [83.98] | 108.49 [88.39] | 88.33 [73.35] | 90.04 [77.78] | 161.49 [109.6] | **< 0.0001** |
| T-wave Amplitude (aVR) | uV | 222.76 [100.47] | 213.99 [83.6] | 120.25 [83.23] | 245.88 [92.95] | 247.92 [110.26] | **< 0.0001** |
| T-wave Amplitude (Lead I) | uV | 202.79 [106.98] | 207.82 [101.21] | 126.33 [84.98] | 212.72 [102.45] | 261.45 [121.55] | **< 0.0001** |
| T-wave Amplitude (Lead II) | uV | 242.89 [125.68] | 221.8 [101.11] | 139.06 [99.58] | 278.42 [119.57] | 235.45 [124.24] | **< 0.0001** |
| T-wave Amplitude (Lead III) | uV | 99.94 [76.99] | 89.54 [65.13] | 100.19 [80.28] | 106.95 [83.29] | 122.78 [88.62] | **< 0.0001** |
| T-wave Amplitude (V1) | uV | 141.4 [98.52] | 129.93 [86.37] | 133.94 [114.83] | 149.02 [99.25] | 237.51 [140.6] | **< 0.0001** |
| T-wave Amplitude (V2) | uV | 257.51 [273.08] | 213.46 [236.15] | 225.11 [246.84] | 303.01 [296.21] | 196.37 [169.48] | **< 0.0001** |
| T-wave Amplitude (V3) | uV | 332.04 [285.08] | 288.19 [257.47] | 238.38 [255.77] | 386.03 [288.47] | 248.34 [187.99] | **< 0.0001** |
| T-wave Amplitude (V4) | uV | 339.18 [246.19] | 302.52 [216.09] | 205.52 [196.79] | 394.07 [244.82] | 300.41 [233.51] | **< 0.0001** |
| T-wave Amplitude (V5) | uV | 312.97 [207.25] | 284.17 [177.46] | 178.98 [145.57] | 359.31 [202.86] | 340.9 [226.15] | **< 0.0001** |
| T-wave Amplitude (V6) | uV | 267.3 [163.14] | 248.55 [141.34] | 153.96 [112.93] | 302.45 [159.2] | 316.96 [184.12] | **< 0.0001** |
| T-wave Hermite Base 1 (aVF) | - | 5.09 [0.99] | 5.12 [1.04] | 4.08 [2.69] | 5.17 [0.74] | 4.91 [1.95] | **< 0.0001** |
| T-wave Hermite Base 1 (aVL) | - | 4.79 [1.7] | 4.95 [1.16] | 3.41 [8.8] | 4.76 [1.67] | 5.29 [0.92] | **< 0.0001** |
| T-wave Hermite Base 1 (aVR) | - | -5.4 [0.54] | -5.47 [0.47] | -4.36 [2.23] | -5.41 [0.45] | -5.61 [0.57] | **< 0.0001** |
| T-wave Hermite Base 1 (Lead I) | - | 5.34 [0.59] | 5.4 [0.52] | 4.35 [4.54] | 5.37 [0.49] | 5.55 [0.59] | **< 0.0001** |
| T-wave Hermite Base 1 (Lead II) | - | 5.35 [0.6] | 5.43 [0.54] | 4.44 [1.58] | 5.37 [0.49] | 5.5 [0.68] | **< 0.0001** |
| T-wave Hermite Base 1 (Lead III) | - | 3.64 [8.4] | 2.32 [8.86] | 2.95 [8.6] | 4.18 [6.51] | -3.65 [8.67] | **< 0.0001** |
| T-wave Hermite Base 1 (V1) | - | -3.09 [9.85] | -3.96 [9.51] | 3.2 [9.56] | -1.98 [9.82] | -5.48 [1.03] | **< 0.0001** |
| T-wave Hermite Base 1 (V2) | - | 5.55 [0.8] | 5.53 [1.03] | 5.56 [1.15] | 5.57 [0.59] | 3.9 [9.39] | **< 0.0001** |
| T-wave Hermite Base 1 (V3) | - | 5.73 [0.52] | 5.76 [0.55] | 5.67 [1.04] | 5.73 [0.43] | 4.83 [3.77] | **< 0.0001** |
| T-wave Hermite Base 1 (V4) | - | 5.68 [0.48] | 5.75 [0.47] | 5.5 [1.38] | 5.66 [0.41] | 5.39 [1.12] | **< 0.0001** |
| T-wave Hermite Base 1 (V5) | - | 5.58 [0.48] | 5.67 [0.45] | 5.17 [1.52] | 5.56 [0.4] | 5.47 [0.71] | **< 0.0001** |
| T-wave Hermite Base 1 (V6) | - | 5.47 [0.49] | 5.57 [0.45] | 4.87 [1.51] | 5.46 [0.41] | 5.5 [0.63] | **< 0.0001** |
| T-wave Hermite Base 2 (aVF) | - | 0.07 [0.25] | 0.06 [0.26] | 0.23 [0.62] | 0.05 [0.2] | 0.09 [0.37] | **< 0.0001** |
| T-wave Hermite Base 2 (aVL) | - | -0.07 [0.31] | -0.05 [0.27] | -0.02 [0.45] | -0.11 [0.32] | -0.08 [0.24] | **< 0.0001** |
| T-wave Hermite Base 2 (aVR) | - | -0.01 [0.17] | -0.01 [0.16] | -0.14 [0.39] | 0 [0.16] | 0 [0.17] | **< 0.0001** |
| T-wave Hermite Base 2 (Lead I) | - | -0.02 [0.18] | -0.01 [0.17] | 0.09 [0.39] | -0.03 [0.16] | -0.03 [0.16] | **< 0.0001** |
| T-wave Hermite Base 2 (Lead II) | - | 0.03 [0.19] | 0.03 [0.18] | 0.18 [0.43] | 0.02 [0.16] | 0.03 [0.22] | **< 0.0001** |
| T-wave Hermite Base 2 (Lead III) | - | 0.12 [0.44] | 0.1 [0.44] | 0.16 [0.62] | 0.13 [0.4] | 0.14 [0.45] | **< 0.0001** |
| T-wave Hermite Base 2 (V1) | - | -0.22 [0.48] | -0.19 [0.41] | -0.32 [0.61] | -0.25 [0.48] | 0.16 [0.32] | **< 0.0001** |
| T-wave Hermite Base 2 (V2) | - | -0.18 [0.26] | -0.17 [0.27] | -0.18 [0.33] | -0.19 [0.23] | 0.14 [0.62] | **< 0.0001** |
| T-wave Hermite Base 2 (V3) | - | -0.09 [0.22] | -0.08 [0.22] | -0.06 [0.36] | -0.1 [0.19] | 0.14 [0.52] | **< 0.0001** |
| T-wave Hermite Base 2 (V4) | - | -0.03 [0.2] | -0.03 [0.2] | 0.06 [0.39] | -0.04 [0.17] | 0.06 [0.26] | **< 0.0001** |
| T-wave Hermite Base 2 (V5) | - | 0 [0.18] | 0 [0.18] | 0.13 [0.41] | -0.01 [0.16] | 0.03 [0.19] | **< 0.0001** |
| T-wave Hermite Base 2 (V6) | - | 0.02 [0.18] | 0.02 [0.18] | 0.18 [0.42] | 0 [0.16] | 0.01 [0.17] | **< 0.0001** |
| T-wave Hermite Error (aVF) | - | 0.03 [0.03] | 0.03 [0.03] | 0.06 [0.04] | 0.03 [0.02] | 0.04 [0.04] | **< 0.0001** |
| T-wave Hermite Error (aVL) | - | 0.04 [0.03] | 0.04 [0.03] | 0.06 [0.04] | 0.05 [0.03] | 0.04 [0.02] | **< 0.0001** |
| T-wave Hermite Error (aVR) | - | 0.03 [0.01] | 0.02 [0.01] | 0.05 [0.03] | 0.02 [0.01] | 0.03 [0.01] | **< 0.0001** |
| T-wave Hermite Error (Lead I) | - | 0.03 [0.01] | 0.03 [0.01] | 0.05 [0.04] | 0.03 [0.01] | 0.03 [0.01] | **< 0.0001** |
| T-wave Hermite Error (Lead II) | - | 0.03 [0.01] | 0.03 [0.01] | 0.05 [0.04] | 0.02 [0.01] | 0.03 [0.02] | **< 0.0001** |
| T-wave Hermite Error (Lead III) | - | 0.05 [0.04] | 0.05 [0.04] | 0.06 [0.04] | 0.05 [0.04] | 0.06 [0.04] | **< 0.0001** |
| T-wave Hermite Error (V1) | - | 0.05 [0.04] | 0.04 [0.04] | 0.06 [0.04] | 0.05 [0.04] | 0.04 [0.03] | **< 0.0001** |
| T-wave Hermite Error (V2) | - | 0.04 [0.02] | 0.04 [0.03] | 0.04 [0.03] | 0.03 [0.02] | 0.05 [0.04] | **< 0.0001** |
| T-wave Hermite Error (V3) | - | 0.03 [0.01] | 0.03 [0.02] | 0.04 [0.03] | 0.03 [0.01] | 0.04 [0.05] | **< 0.0001** |
| T-wave Hermite Error (V4) | - | 0.02 [0.01] | 0.02 [0.01] | 0.03 [0.03] | 0.02 [0.01] | 0.02 [0.02] | **< 0.0001** |
| T-wave Hermite Error (V5) | - | 0.02 [0.01] | 0.02 [0.01] | 0.04 [0.04] | 0.02 [0.01] | 0.02 [0.01] | **< 0.0001** |
| T-wave Hermite Error (V6) | - | 0.02 [0.01] | 0.02 [0.01] | 0.04 [0.04] | 0.02 [0.01] | 0.02 [0.01] | **< 0.0001** |
| T-wave Hermite Width (aVF) | ms | 40.97 [7.69] | 42.02 [8.16] | 43.34 [15.88] | 39.98 [6.23] | 44.45 [11.71] | **< 0.0001** |
| T-wave Hermite Width (aVL) | ms | 41.1 [10.69] | 40.44 [9.03] | 42.97 [15.12] | 41.16 [11.04] | 43.02 [10.62] | **< 0.0001** |
| T-wave Hermite Width (aVR) | ms | 41.14 [5.33] | 41.63 [4.96] | 43.58 [12.28] | 40.49 [4.69] | 44.14 [5.77] | **< 0.0001** |
| T-wave Hermite Width (Lead I) | ms | 41.19 [5.83] | 41.25 [5.41] | 43.77 [12.3] | 40.8 [5.23] | 43.42 [6.4] | **< 0.0001** |
| T-wave Hermite Width (Lead II) | ms | 41.15 [5.72] | 42.05 [5.46] | 44.1 [12.93] | 40.27 [4.86] | 44.58 [6.33] | **< 0.0001** |
| T-wave Hermite Width (Lead III) | ms | 40.24 [12.88] | 40.52 [13.71] | 42.59 [17.27] | 39.59 [11.26] | 42.6 [18.12] | **< 0.0001** |
| T-wave Hermite Width (V1) | ms | 43.03 [14.46] | 42.08 [12.38] | 47.4 [18.79] | 42.82 [14.87] | 44.75 [9.82] | **< 0.0001** |
| T-wave Hermite Width (V2) | ms | 45.82 [8.34] | 45.71 [8.61] | 47.74 [11.18] | 45.6 [7.4] | 44.12 [14.99] | **< 0.0001** |
| T-wave Hermite Width (V3) | ms | 45.36 [6.96] | 46.13 [7.12] | 47.72 [10.45] | 44.58 [5.95] | 45.18 [12.11] | **< 0.0001** |
| T-wave Hermite Width (V4) | ms | 43.5 [6.24] | 44.62 [6.08] | 46.7 [11.11] | 42.43 [5.2] | 44.72 [8.27] | **< 0.0001** |
| T-wave Hermite Width (V5) | ms | 41.93 [5.94] | 43.1 [5.74] | 44.54 [12.09] | 40.89 [4.94] | 44.36 [6.73] | **< 0.0001** |

| | | | | | | | |
|---|---|---|---|---|---|---|---|
| T-wave Hermite Width (V6) | ms | 40.82 [5.68] | 41.79 [5.53] | 43.23 [11.79] | 39.86 [4.75] | 43.62 [6.3] | **< 0.0001** |
| X axis of the P-wave VCG Loop | - | 77.54 [35.39] | 80.15 [34.95] | 66.87 [50.34] | 77.83 [33.26] | 71.82 [40.52] | **< 0.0001** |
| Y axis of the P-wave VCG Loop | - | 107.58 [55.76] | 106.01 [54.71] | 98.79 [73.42] | 110.73 [53.79] | 97.24 [54.93] | **< 0.0001** |
| Z axis of the P-wave VCG Loop | - | -27.21 [55.79] | -21.16 [54.42] | -23.84 [58.48] | -32.3 [55.77] | -16.97 [57.94] | **< 0.0001** |

ECG, electrocardiogram. VCG, vectorcardiographic. QTc, corrected QT interval. Tpec, corrected T-peak to T-end interval. TMV, t-wave's morphological variations index.
aVF, augmented vector foot. aVR, augmented vector right. aVL, augmented vector left. ms, miliseconds. uV, micro-volts.
Bold indicates P< 0.001.

**Supplementary Table 6. CMR measures for all individuals and ECG phenotypes in the study population**

| Type | All (N=54,137) | Deep S-wave cluster (N=18,872) | Ventricular heterogeneity cluster (N=6,455) | Prominent T-wave cluster (N=27,654) | Wide-QRS cluster (N=1,156) | P-Value |
|---|---|---|---|---|---|---|
| BSA, $m^2$ | 1.85 [0.3] | 1.85 [0.3] | 1.86 [0.3] | 1.84 [0.29] | 1.92 [0.28] | **< 0.0001** |
| LVEDV, ml | 141.28 [44.62] | 142.78 [45.06] | 142.05 [46.2] | 139.77 [43.86] | 146.59 [43.45] | **< 0.0001** |
| LVESV, ml | 56.31 [23.55] | 57.21 [23.93] | 55.61 [24.56] | 55.64 [23.1] | 60.46 [23.32] | **< 0.0001** |
| LVM, g | 81.16 [31.47] | 81.16 [31.26] | 83.83 [34.67] | 80.15 [30.43] | 91.12 [30.47] | **< 0.0001** |
| LVSV, ml | 84.41 [25.13] | 85.48 [25.12] | 84.54 [26.55] | 83.61 [24.74] | 86.14 [25.15] | **< 0.0001** |
| LVEF, % | 59.88 [7.75] | 59.73 [7.68] | 60.36 [8.46] | 59.9 [7.66] | 59.16 [7.67] | **< 0.0001** |
| LVMVR, g/ml | 0.57 [0.11] | 0.57 [0.11] | 0.59 [0.13] | 0.57 [0.11] | 0.61 [0.13] | **< 0.0001** |
| RVEDV, ml | 149.97 [51.28] | 152.06 [52.13] | 147.59 [50.34] | 148.73 [50.65] | 162.48 [52.91] | **< 0.0001** |
| RVESV, ml | 63.55 [28.46] | 64.78 [29.24] | 61.70 [27.25] | 62.71 [27.9] | 77.83 [30.7] | **< 0.0001** |
| RVSV, ml | 86.14 [26.88] | 86.91 [27.17] | 85.84 [27.37] | 85.71 [26.55] | 85.21 [28.05] | **< 0.0001** |
| RVEF, % | 57.53 [7.79] | 57.28 [7.86] | 58.08 [7.9] | 57.73 [7.6] | 52.77 [8.8] | **< 0.0001** |
| WT_AHA_1, mm | 8.81 [2] | 8.82 [1.97] | 8.99 [2.17] | 8.74 [1.96] | 9.43 [2.13] | **< 0.0001** |
| WT_AHA_2, mm | 8.79 [2.17] | 8.80 [2.19] | 8.98 [2.35] | 8.71 [2.1] | 9.56 [2.33] | **< 0.0001** |
| WT_AHA_3, mm | 7.75 [2.01] | 7.79 [2.02] | 7.97 [2.19] | 7.66 [1.93] | 8.48 [2.11] | **< 0.0001** |
| WT_AHA_4, mm | 7.48 [1.67] | 7.53 [1.7] | 7.67 [1.81] | 7.39 [1.61] | 8.02 [1.71] | **< 0.0001** |
| WT_AHA_5, mm | 7.28 [1.53] | 7.31 [1.53] | 7.41 [1.7] | 7.21 [1.46] | 7.73 [1.64] | **< 0.0001** |
| WT_AHA_6, mm | 7.43 [1.63] | 7.44 [1.61] | 7.61 [1.79] | 7.36 [1.6] | 7.81 [1.73] | **< 0.0001** |
| WT_AHA_7, mm | 6.5 [1.49] | 6.56 [1.49] | 6.71 [1.63] | 6.39 [1.44] | 7.01 [1.63] | **< 0.0001** |
| WT_AHA_8, mm | 7.35 [1.91] | 7.45 [1.96] | 7.57 [2.17] | 7.21 [1.79] | 8.04 [2.04] | **< 0.0001** |
| WT_AHA_9, mm | 7.53 [1.95] | 7.62 [2.02] | 7.74 [2.24] | 7.41 [1.84] | 8.24 [2.14] | **< 0.0001** |
| WT_AHA_10, mm | 6.80 [1.61] | 6.83 [1.65] | 6.97 [1.82] | 6.72 [1.54] | 7.4 [1.79] | **< 0.0001** |
| WT_AHA_11, mm | 6.41 [1.36] | 6.38 [1.36] | 6.57 [1.53] | 6.37 [1.32] | 6.82 [1.43] | **< 0.0001** |
| WT_AHA_12, mm | 6.31 [1.34] | 6.30 [1.32] | 6.48 [1.55] | 6.26 [1.3] | 6.68 [1.42] | **< 0.0001** |
| WT_AHA_13, mm | 5.68 [1.11] | 5.69 [1.11] | 5.76 [1.21] | 5.64 [1.08] | 6.04 [1.37] | **< 0.0001** |
| WT_AHA_14, mm | 5.82 [1.29] | 5.85 [1.31] | 5.88 [1.37] | 5.77 [1.26] | 6.38 [1.59] | **< 0.0001** |
| WT_AHA_15, mm | 5.63 [1.19] | 5.6 [1.16] | 5.72 [1.33] | 5.61 [1.17] | 5.94 [1.33] | **< 0.0001** |
| WT_AHA_16, mm | 5.71 [1.19] | 5.68 [1.18] | 5.80 [1.36] | 5.69 [1.16] | 5.96 [1.28] | **< 0.0001** |
| WT_Global, mm | 9.17 [2.09] | 9.19 [2.07] | 9.37 [2.3] | 9.09 [2.04] | 9.93 [2.13] | **< 0.0001** |
| Strain | -18.18 [2.76] | -18.31 [2.81] | -18.01 [3.02] | -18.16 [2.66] | -17.54 [3.1] | **< 0.0001** |

Number [%], median [interquartile range], bold indicates $P < 0.001$

CMR, cardiac magnetic resonance. BMI, body mass index. SBP, systolic blood pressure. DBP, diastolic blood pressure. BSA, body surface area. LVEDV, left ventricular end-diastolic volume. LVESV, left ventricular end-systolic volume. LVM, left ventricular mass. LVEF, left ventricular ejection fraction. RVEDV, right ventricular end-diastolic volume. RVESV, right ventricular end-systolic

**Supplementary Table 7. Correlation of ECG phenotype scores with demographics and CMR measures**

| Phenotype | Feature | Pearson correlation coefficient | P-value |
| --- | --- | --- | --- |
| Deep S-wave | Age | -0.04 | **1.00E-16** |
| Deep S-wave | BMI | -0.01 | 0.001 |
| Deep S-wave | BSA | 0.00 | 0.67 |
| Deep S-wave | DBP | 0.04 | **2.26E-19** |
| Deep S-wave | Height | 0.00 | 0.75 |
| Deep S-wave | LVEDV | 0.03 | **7.93E-08** |
| Deep S-wave | LVEF | -0.01 | 0.01 |
| Deep S-wave | LVESV | 0.02 | **1.18E-05** |
| Deep S-wave | LVM | -0.02 | **0.0003** |
| Deep S-wave | LVMVR | -0.07 | **1.04E-51** |
| Deep S-wave | LVSV | 0.02 | **2.80E-07** |
| Deep S-wave | RA_min | 0.02 | 0.01 |
| Deep S-wave | RVEDV | 0.05 | **8.66E-23** |
| Deep S-wave | RVEF | -0.03 | **1.45E-12** |
| Deep S-wave | RVESV | 0.05 | **2.93E-26** |
| Deep S-wave | RVSV | 0.03 | **2.06E-12** |
| Deep S-wave | SBP | -0.02 | **0.000201774** |
| Deep S-wave | strain | -0.05 | **2.33E-19** |
| Deep S-wave | WT_AHA_1 | -0.02 | **0.0003** |
| Deep S-wave | WT_AHA_10 | -0.01 | 0.02 |
| Deep S-wave | WT_AHA_11 | -0.05 | **2.69E-20** |
| Deep S-wave | WT_AHA_12 | -0.04 | **3.08E-12** |
| Deep S-wave | WT_AHA_13 | -0.02 | 0.01 |
| Deep S-wave | WT_AHA_14 | -0.01 | 0.22 |
| Deep S-wave | WT_AHA_15 | -0.05 | **2.83E-18** |
| Deep S-wave | WT_AHA_16 | -0.05 | **1.93E-19** |
| Deep S-wave | WT_AHA_2 | -0.03 | **3.70E-07** |
| Deep S-wave | WT_AHA_3 | -0.02 | 0.004 |
| Deep S-wave | WT_AHA_4 | 0.00 | 0.99 |
| Deep S-wave | WT_AHA_5 | 0.00 | 0.42 |
| Deep S-wave | WT_AHA_6 | -0.02 | 0.001 |
| Deep S-wave | WT_AHA_7 | 0.01 | 0.19 |
| Deep S-wave | WT_AHA_8 | 0.03 | **4.77E-06** |
| Deep S-wave | WT_AHA_9 | 0.01 | 0.04 |
| Deep S-wave | WT_Global | -0.02 | 0.001 |
| Ventricular heterogeneity | Age | 0.00 | 0.53 |
| Ventricular heterogeneity | BMI | 0.01 | 0.05 |
| Ventricular heterogeneity | BSA | -0.01 | 0.01 |
| Ventricular heterogeneity | DBP | 0.05 | **1.58E-29** |
| Ventricular heterogeneity | Height | -0.02 | **3.27E-05** |
| Ventricular heterogeneity | LVEDV | -0.02 | 0.001 |
| Ventricular heterogeneity | LVEF | 0.01 | 0.003 |
| Ventricular heterogeneity | LVESV | -0.01 | 0.02 |

| | | | |
|---|---|---|---|
| Ventricular heterogeneity | LVM | 0.02 | **4.50E-05** |
| Ventricular heterogeneity | LVMVR | 0.06 | **2.54E-38** |
| Ventricular heterogeneity | LVSV | -0.02 | **0.000193842** |
| Ventricular heterogeneity | RA_min | -0.05 | **1.23E-20** |
| Ventricular heterogeneity | RVEDV | -0.07 | **8.82E-47** |
| Ventricular heterogeneity | RVEF | 0.06 | **1.23E-36** |
| Ventricular heterogeneity | RVESV | -0.08 | **1.09E-60** |
| Ventricular heterogeneity | RVSV | -0.04 | **1.53E-20** |
| Ventricular heterogeneity | SBP | 0.04 | **1.39E-20** |
| Ventricular heterogeneity | ScoreC4 | 0.03 | **5.50E-11** |
| Ventricular heterogeneity | strain | 0.05 | **4.01E-18** |
| Ventricular heterogeneity | WT_AHA_1 | 0.03 | **4.69E-09** |
| Ventricular heterogeneity | WT_AHA_10 | 0.05 | **4.49E-21** |
| Ventricular heterogeneity | WT_AHA_11 | 0.05 | **4.64E-20** |
| Ventricular heterogeneity | WT_AHA_12 | 0.06 | **3.92E-24** |
| Ventricular heterogeneity | WT_AHA_13 | 0.03 | **2.11E-07** |
| Ventricular heterogeneity | WT_AHA_14 | 0.01 | 0.01 |
| Ventricular heterogeneity | WT_AHA_15 | 0.03 | **5.67E-09** |
| Ventricular heterogeneity | WT_AHA_16 | 0.03 | **1.03E-09** |
| Ventricular heterogeneity | WT_AHA_2 | 0.04 | **4.36E-10** |
| Ventricular heterogeneity | WT_AHA_3 | 0.05 | **1.34E-21** |
| Ventricular heterogeneity | WT_AHA_4 | 0.05 | **1.79E-21** |
| Ventricular heterogeneity | WT_AHA_5 | 0.04 | **8.90E-14** |
| Ventricular heterogeneity | WT_AHA_6 | 0.05 | **5.33E-18** |
| Ventricular heterogeneity | WT_AHA_7 | 0.08 | **2.51E-42** |
| Ventricular heterogeneity | WT_AHA_8 | 0.08 | **1.97E-40** |
| Ventricular heterogeneity | WT_AHA_9 | 0.07 | **1.26E-32** |
| Ventricular heterogeneity | WT_Global | 0.05 | **4.64E-17** |
| Prominent T-wave | Age | -0.03 | **8.52E-12** |
| Prominent T-wave | BMI | -0.02 | **8.17E-06** |
| Prominent T-wave | BSA | -0.04 | **1.07E-15** |
| Prominent T-wave | DBP | -0.07 | **4.80E-48** |
| Prominent T-wave | Height | -0.03 | **5.20E-15** |
| Prominent T-wave | LVEDV | -0.06 | **5.50E-36** |
| Prominent T-wave | LVEF | 0.03 | **1.42E-12** |
| Prominent T-wave | LVESV | -0.07 | **1.27E-42** |
| Prominent T-wave | LVM | -0.07 | **9.11E-48** |
| Prominent T-wave | LVMVR | -0.03 | **2.55E-11** |
| Prominent T-wave | LVSV | -0.04 | **8.96E-18** |
| Prominent T-wave | RA_min | -0.01 | 0.28 |
| Prominent T-wave | RVEDV | -0.05 | **3.35E-28** |
| Prominent T-wave | RVEF | 0.07 | **3.21E-45** |
| Prominent T-wave | RVESV | -0.07 | **8.49E-52** |
| Prominent T-wave | RVSV | -0.02 | **8.82E-06** |
| Prominent T-wave | SBP | -0.04 | **4.73E-18** |
| Prominent T-wave | strain | -0.02 | **1.94E-05** |
| Prominent T-wave | WT_AHA_1 | -0.06 | **3.54E-27** |

| | | | |
|---|---|---|---|
| Prominent T-wave | WT_AHA_10 | -0.09 | **5.16E-61** |
| Prominent T-wave | WT_AHA_11 | -0.05 | **4.15E-18** |
| Prominent T-wave | WT_AHA_12 | -0.06 | **1.09E-28** |
| Prominent T-wave | WT_AHA_13 | -0.08 | **1.87E-41** |
| Prominent T-wave | WT_AHA_14 | -0.08 | **2.85E-44** |
| Prominent T-wave | WT_AHA_15 | -0.05 | **6.73E-16** |
| Prominent T-wave | WT_AHA_16 | -0.04 | **2.04E-11** |
| Prominent T-wave | WT_AHA_2 | -0.06 | **2.08E-29** |
| Prominent T-wave | WT_AHA_3 | -0.08 | **5.73E-51** |
| Prominent T-wave | WT_AHA_4 | -0.09 | **3.61E-63** |
| Prominent T-wave | WT_AHA_5 | -0.08 | **5.97E-43** |
| Prominent T-wave | WT_AHA_6 | -0.06 | **1.50E-24** |
| Prominent T-wave | WT_AHA_7 | -0.13 | **1.04E-113** |
| Prominent T-wave | WT_AHA_8 | -0.14 | **1.23E-136** |
| Prominent T-wave | WT_AHA_9 | -0.12 | **2.18E-107** |
| Prominent T-wave | WT_Global | -0.08 | **1.04E-49** |
| Wide-QRS | Age | 0.05 | **1.76E-27** |
| Wide-QRS | BMI | 0.01 | 0.13 |
| Wide-QRS | BSA | 0.06 | **8.20E-31** |
| Wide-QRS | DBP | -0.01 | 0.01 |
| Wide-QRS | Height | 0.07 | **1.35E-60** |
| Wide-QRS | LVEDV | 0.08 | **2.65E-56** |
| Wide-QRS | LVEF | -0.05 | **3.29E-21** |
| Wide-QRS | LVESV | 0.08 | **1.25E-62** |
| Wide-QRS | LVM | 0.08 | **1.23E-67** |
| Wide-QRS | LVMVR | 0.03 | **4.42E-11** |
| Wide-QRS | LVSV | 0.05 | **4.94E-30** |
| Wide-QRS | RA_min | 0.07 | **1.32E-30** |
| Wide-QRS | RVEDV | 0.11 | **2.92E-123** |
| Wide-QRS | RVEF | -0.14 | **2.86E-193** |
| Wide-QRS | RVESV | 0.15 | **7.87E-225** |
| Wide-QRS | RVSV | 0.05 | **7.17E-24** |
| Wide-QRS | SBP | -0.01 | 0.24 |
| Wide-QRS | strain | 0.02 | 0.004 |
| Wide-QRS | WT_AHA_1 | 0.05 | **3.86E-22** |
| Wide-QRS | WT_AHA_10 | 0.07 | **3.33E-31** |
| Wide-QRS | WT_AHA_11 | 0.04 | **2.54E-13** |
| Wide-QRS | WT_AHA_12 | 0.04 | **6.89E-15** |
| Wide-QRS | WT_AHA_13 | 0.08 | **1.01E-49** |
| Wide-QRS | WT_AHA_14 | 0.09 | **2.36E-59** |
| Wide-QRS | WT_AHA_15 | 0.06 | **1.40E-28** |
| Wide-QRS | WT_AHA_16 | 0.05 | **3.37E-20** |
| Wide-QRS | WT_AHA_2 | 0.05 | **5.46E-21** |
| Wide-QRS | WT_AHA_3 | 0.05 | **1.09E-19** |
| Wide-QRS | WT_AHA_4 | 0.06 | **9.87E-30** |
| Wide-QRS | WT_AHA_5 | 0.06 | **8.99E-27** |
| Wide-QRS | WT_AHA_6 | 0.04 | **1.89E-14** |

| | | | |
|---|---|---|---|
| Wide-QRS | WT_AHA_7 | 0.09 | **1.26E-51** |
| Wide-QRS | WT_AHA_8 | 0.08 | **1.80E-49** |
| Wide-QRS | WT_AHA_9 | 0.08 | **9.76E-41** |
| Wide-QRS | WT_Global | 0.07 | **1.37E-32** |

Bold indicates $P < 0.05/142=0.00035$. BMI, body mass index. SBP, systolic blood pressure. DBP, diastolic blood pressure. BSA, body surface area. LVEDV, left ventricular end-diastolic volume. LVESV, left ventricular end-systolic volume. LVM, left ventricular mass. LVEF, left ventricular ejection fraction. RVEDV, right ventricular end-diastolic volume. RVESV, right ventricular end-systolic volume. RVEF, right ventricular ejection fraction. WT, wall thickness. AHA, american heart association guidelines for model segmentation in CMR.

**Supplementary Table 8. Percentage variance explained of ECG phenotype scores by CMR measures**

| Phenotype | R2 | MAE | RMSE | LVEDV | LVM | LVESV | LVMVR | RVEDV | RVESV | WT |
|---|---|---|---|---|---|---|---|---|---|---|
| Deep S-wave | 0.01 | 0.35 | 0.41 | -0.06 [0.001] | 0.002 [0.89] | 0.003 [0.65] | -0.05 [<0.001] | 0.04 [<0.001] | 0.03 [<0.001] | 0.02 [<0.001] |
| Ventricular heterogeneity | 0.02 | 0.37 | 0.45 | 0.09 [<0.001] | -0.01 [0.65] | 0.01 [0.04] | 0.03 [0.03] | -0.08 [<0.001] | -0.06 [<0.001] | 0.02 [<0.001] |
| Prominent T-wave | 0.01 | 0.5 | 0.59 | -0.06 [0.02] | 0.04 [0.09] | 0.01 [0.28] | 0.01 [0.50] | 0.08 [<0.001] | -0.08 [<0.001] | -0.07 [<0.001] |
| Wide-QRS | 0.03 | 0.26 | 0.39 | 0.02 [0.24] | -0.04 [0.01] | -0.03 [<0.001] | 0.01 [0.31] | -0.04 [<0.001] | 0.12 [<0.001] | 0.02 [<0.001] |

R2, coefficient of determination. MAE, mean absolute error. RMSE, root mean squared error. LVEDV, left ventricular end-diastolic volume. LVESV, left ventricular end-systolic volume. LVM, left ventricular mass. RVEDV, right ventricular end-diastolic volume. RVESV, right ventricular end-systolic volume. WT, wall thickness.

**Supplementary Table 9. Cox-models for incident risk of CVD and cardiovascular events for each ECG phenotype score**

| **Deep S-wave score: Hazard ratio for cardiovascular risk** | | | | | | |
|---|---|---|---|---|---|---|
| **Type of CVD** | **Univariate Model** | | | **Multivariate Model** | | |
| | **HR** | **(95% CI)** | **P-Value** | **HR** | **(95% CI)** | **P-Value** |
| AF | 0.77 | (0.65-0.91) | 0.001 | 0.86 | (0.73-1.01) | 0.06 |
| HF | 0.68 | (0.51-0.88) | 0.004 | 0.78 | (0.60-1.02) | 0.07 |
| CD | 0.73 | (0.59-0.91) | 0.003 | 0.83 | (0.68-1.02) | 0.08 |
| **IHD** | **0.72** | **(0.60-0.83)** | **< 0.001** | **0.80** | **(0.69-0.92)** | **0.001** |
| **CM** | **0.36** | **(0.21-0.62)** | **< 0.001** | **0.39** | **(0.23-0.67)** | **0.001** |
| **CVD** | **0.78** | **(0.72-0.86)** | **< 0.001** | **0.87** | **(0.79-0.95)** | **0.004** |
| **Ventricular heterogeneity score: Hazard ratio for cardiovascular risk** | | | | | | |
| **AF** | **1.45** | **(1.25-1.67)** | **< 0.001** | **1.42** | **(1.23-1.64)** | **< 0.001** |
| **HF** | **2.29** | **(1.82-2.89)** | **< 0.001** | **2.19** | **(1.74-2.76)** | **< 0.001** |
| **CD** | **1.58** | **(1.31-1.9)** | **< 0.001** | **1.54** | **(1.29-1.85)** | **< 0.001** |
| **IHD** | **1.52** | **(1.33-1.72)** | **< 0.001** | **1.49** | **(1.30-1.68)** | **< 0.001** |
| **CM** | **4.36** | **(2.66-7.13)** | **< 0.001** | **4.23** | **(2.59-6.91)** | **< 0.001** |
| **CVD** | **1.41** | **(1.31-1.53)** | **< 0.001** | **1.40** | **(1.29-1.52)** | **< 0.001** |
| **Prominent T-wave score: Hazard ratio for cardiovascular risk** | | | | | | |
| **AF** | **0.78** | **(0.70-0.87)** | **< 0.001** | **0.82** | **(0.74-0.92)** | **< 0.001** |
| **HF** | **0.57** | **(0.48-0.67)** | **< 0.001** | **0.61** | **(0.52-0.72)** | **< 0.001** |
| **CD** | **0.36** | **(0.32-0.44)** | **< 0.001** | **0.39** | **(0.34-0.44)** | **< 0.001** |
| IHD | 0.85 | (0.77-0.94) | 0.003 | 0.90 | (0.81-0.99) | 0.04 |
| **CM** | **0.41** | **(0.29-0.58)** | **< 0.001** | **0.43** | **(0.31-0.61)** | **< 0.001** |
| **CVD** | **0.74** | **(0.70-0.78)** | **< 0.001** | **0.77** | **(0.73-0.82)** | **< 0.001** |
| **Wide-QRS score: Hazard ratio for cardiovascular risk** | | | | | | |
| AF | 1.33 | (1.15-1.55) | **< 0.001** | 1.14 | (0.99-1.33) | 0.08 |
| **HF** | **1.63** | **(1.29-2.05)** | **< 0.001** | **1.34** | **(1.08-1.67)** | 0.008 |
| **CD** | **3.89** | **(3.44-4.4)** | **< 0.001** | **3.11** | **(2.75-3.52)** | **< 0.001** |
| IHD | 1.10 | (0.95-1.28) | 0.2 | - | - | - |
| **CM** | **2.09** | **(1.36-3.23)** | **< 0.001** | **1.83** | **(1.20-2.80)** | **0.005** |
| **CVD** | **1.52** | **(1.40-1.65)** | **< 0.001** | **1.32** | **(1.22-1.43)** | **< 0.001** |

Bold indicates Bonferroni adjusted $P < 0.008$.

AF, atrial fibrillation. HF, heart failure. CD, conduction disorders. IHD, ischemic heart disease. CVD, cardiovascular disease. HR, hazard ratio. CI, confidence interval.

**Supplementary Table 10. GWAS summary statistics and nearest genes for each lead and secondary variant**

| Phenotype | Lead SNV | Locus | start | end | source | Chr | BP (Hg38) | Reference Allele | Effect Allele | MAF | Beta | SE | P-Value | Nearest gene |
|---|---|---|---|---|---|---|---|---|---|---|---|---|---|---|
| Deep S-wave | chr1:3345694:C:T | 1 | 2845694 | 3845694 | LV | 1 | 3345694 | C | T | 0.099 | -0.073 | 0.011 | 5.83E-12 | *PRDM16* |
| Deep S-wave | chr2:40533143:C:T | 2 | 40353318 | 42429038 | LV | 2 | 40533143 | C | T | 0.042 | -0.096 | 0.015 | 6.16E-10 | *SLC8A1* |
| Deep S-wave | chr2:41929038:C:T | 2 | 40353318 | 42429038 | sec | 2 | 41929038 | T | C | 0.609 | 0.037 | 0.006 | 4.86E-09 | *LINC01914* |
| Deep S-wave | chr2:54666906:C:T | 3 | 54166906 | 55166906 | LV | 2 | 54666906 | T | C | 0.725 | -0.050 | 0.007 | 6.55E-13 | *SPTBN1* |
| Deep S-wave | chr2:105488399:C:T | 4 | 104988399 | 105988399 | LV | 2 | 105488399 | T | C | 0.337 | -0.037 | 0.007 | 1.77E-08 | *FHL2* |
| Deep S-wave | chr2:178740015:A:G | 5 | 178272964 | 179388220 | LV | 2 | 178740015 | G | A | 0.046 | 0.111 | 0.015 | 4.82E-14 | *TTN* |
| Deep S-wave | chr3:38605556:C:T | 6 | 38242538 | 39242538 | sec | 3 | 38605556 | C | T | 0.187 | -0.050 | 0.008 | 6.22E-10 | *SCN5A* |
| Deep S-wave | chr3:38742538:C:T | 6 | 38242538 | 39242538 | LV | 3 | 38742538 | T | C | 0.587 | -0.047 | 0.006 | 1.26E-13 | *SCN10A* |
| Deep S-wave | chr3:53248974:C:T | 7 | 52748974 | 53748974 | LV | 3 | 53248974 | T | C | 0.123 | -0.075 | 0.009 | 1.01E-15 | *TKT* |
| Deep S-wave | chr3:184723075:C:T | 8 | 184223075 | 185223075 | LV | 3 | 184723075 | T | C | 0.517 | 0.035 | 0.006 | 2.39E-08 | *LOC107986163* |
| Deep S-wave | chr5:173216465:G:GC | 9 | 172929097 | 174153410 | LV | 5 | 173216465 | GC | G | 0.161 | 0.054 | 0.008 | 1.73E-10 | *NKX2-5* |
| Deep S-wave | chr6:7520632:A:AACT | 10 | 7020632 | 8020632 | LV | 6 | 7520632 | A | AACT | 0.163 | 0.049 | 0.008 | 7.46E-09 | *DSP-AS1* |
| Deep S-wave | chr6:36679512:A:G | 11 | 36179512 | 37179512 | LV | 6 | 36679512 | G | A | 0.198 | 0.067 | 0.008 | 6.48E-18 | *CDKN1A* |
| Deep S-wave | chr7:46597651:C:T | 12 | 46097651 | 47097651 | LV | 7 | 46597651 | T | C | 0.574 | -0.039 | 0.006 | 9.25E-10 | *LOC730338* |
| Deep S-wave | chr8:8684610:C:T | 13 | 8180708 | 10730430 | LV | 8 | 8684610 | T | C | 0.397 | -0.042 | 0.006 | 3.02E-11 | *LOC124901881* |
| Deep S-wave | chr8:105648431:C:T | 14 | 105148431 | 106148431 | LV | 8 | 105648431 | T | C | 0.136 | -0.050 | 0.009 | 3.73E-08 | *ZFPM2* |
| Deep S-wave | chr10:33345034:C:T | 15 | 32845034 | 33845034 | LV | 10 | 33345034 | C | T | 0.092 | -0.111 | 0.011 | 8.78E-25 | *NRP1* |
| Deep S-wave | chr10:52464217:A:G | 16 | 51964217 | 52964217 | LV | 10 | 52464217 | A | G | 0.759 | -0.050 | 0.007 | 3.17E-12 | *LNCAROD* |
| Deep S-wave | chr10:90927368:C:G | 17 | 90427368 | 91427368 | LV | 10 | 90927368 | C | G | 0.552 | 0.035 | 0.006 | 2.14E-08 | *ANKRD1* |
| Deep S-wave | chr10:110816937:C:T | 18 | 110316937 | 111316937 | LV | 10 | 110816937 | T | C | 0.864 | 0.052 | 0.009 | 8.14E-09 | *RBM20* |
| Deep S-wave | chr11:2463573:C:T | 19 | 1963573 | 2963573 | LV | 11 | 2463573 | T | C | 0.912 | -0.067 | 0.011 | 1.26E-09 | *TRPM5* |
| Deep S-wave | chr12:114924125:A:G | 20 | 114424125 | 115424125 | LV | 12 | 114924125 | A | G | 0.729 | -0.100 | 0.007 | 1.97E-45 | *TBX3-AS1* |
| Deep S-wave | chr13:50243690:C:T | 21 | 49743690 | 50743690 | LV | 13 | 50243690 | C | T | 0.376 | 0.039 | 0.006 | 1.48E-09 | *LOC124900337* |
| Deep S-wave | chr18:22079043:A:G | 22 | 20882195 | 24094996 | LV | 18 | 22079043 | A | G | 0.249 | -0.039 | 0.007 | 4.07E-08 | *LOC124904259* |
| Deep S-wave | chr18:35090057:C:T | 23 | 34590057 | 35590057 | LV | 18 | 35090057 | T | C | 0.689 | 0.037 | 0.007 | 4.46E-08 | *MAPRE2* |
| Deep S-wave | chr20:35206575:A:G | 24 | 33847029 | 36694375 | LV | 20 | 35206575 | G | A | 0.268 | -0.040 | 0.007 | 1.35E-08 | *MMP24-AS1-EDEM2* |
| Ventricular heterogeneity | chr1:6212077:A:G | 1 | 5712077 | 6712077 | LV | 1 | 6212077 | A | G | 0.317 | 0.055 | 0.007 | 3.49E-16 | *RNF207* |
| Ventricular heterogeneity | chr1:40785289:C:T | 2 | 40285289 | 41285289 | LV | 1 | 40785289 | C | T | 0.022 | -0.185 | 0.021 | 8.19E-19 | *KCNQ4* |
| Ventricular heterogeneity | chr1:54276945:A:G | 3 | 53776945 | 54776945 | LV | 1 | 54276945 | A | G | 0.563 | -0.047 | 0.006 | 8.33E-14 | *SSBP3* |
| Ventricular heterogeneity | chr1:61429917:A:C | 4 | 60929917 | 61929917 | LV | 1 | 61429917 | C | A | 0.504 | -0.044 | 0.006 | 1.94E-12 | *NFIA* |
| Ventricular heterogeneity | chr1:168718274:C:T | 5 | 168218274 | 169218274 | LV | 1 | 168718274 | T | C | 0.266 | 0.050 | 0.007 | 1.28E-12 | *DPT* |
| Ventricular heterogeneity | chr2:178857204:A:T | 6 | 176810900 | 180205849 | LV | 2 | 178857204 | A | T | 0.057 | -0.097 | 0.013 | 5.04E-13 | *CCDC141* |
| Ventricular heterogeneity | chr3:38645878:C:T | 7 | 38145878 | 39145878 | LV | 3 | 38645878 | T | C | 0.977 | -0.307 | 0.023 | 1.80E-40 | *SCN5A* |
| Ventricular heterogeneity | chr8:105335669:A:T | 8 | 104835669 | 105835669 | LV | 8 | 105335669 | T | A | 0.038 | 0.103 | 0.016 | 1.84E-10 | *ZFPM2* |
| Ventricular heterogeneity | chr11:2463573:C:T | 9 | 1963573 | 2963573 | LV | 11 | 2463573 | T | C | 0.912 | 0.078 | 0.011 | 1.02E-12 | *TRPM5* |
| Ventricular heterogeneity | chr11:65592439:C:T | 10 | 65092439 | 66092439 | LV | 11 | 65592439 | C | T | 0.735 | 0.043 | 0.007 | 1.57E-09 | *EHBP1L1* |
| Ventricular heterogeneity | chr12:24446644:A:G | 11 | 23946644 | 24946644 | LV | 12 | 24446644 | A | G | 0.489 | -0.054 | 0.006 | 4.72E-18 | *SOX5* |
| Ventricular heterogeneity | chr13:73944073:A:G | 12 | 73444073 | 74444073 | LV | 13 | 73944073 | G | A | 0.367 | 0.049 | 0.006 | 3.34E-14 | *KLF12* |
| Ventricular heterogeneity | chr14:23439686:C:G | 13 | 22939686 | 23939686 | LV | 14 | 23439686 | G | C | 0.014 | 0.148 | 0.027 | 2.99E-08 | *MYH7* |
| Ventricular heterogeneity | chr16:959667:A:G | 14 | 459667 | 1459667 | LV | 16 | 959667 | A | G | 0.375 | 0.037 | 0.006 | 8.05E-09 | *LMF1* |
| Ventricular heterogeneity | chr16:11597897:C:T | 15 | 11097897 | 12097897 | LV | 16 | 11597897 | T | C | 0.486 | -0.056 | 0.006 | 2.90E-19 | *LITAF* |
| Prominent T-wave | chr1:6219310:C:G | 1 | 5719310 | 6719310 | LV | 1 | 6219310 | G | C | 0.273 | -0.053 | 0.007 | 2.56E-14 | *RNF207* |
| Prominent T-wave | chr1:9441433:A:G | 2 | 8941433 | 9941433 | LV | 1 | 9441433 | G | A | 0.079 | -0.067 | 0.012 | 6.98E-09 | *LINC02606* |
| Prominent T-wave | chr1:54270301:C:T | 3 | 53770301 | 54770301 | LV | 1 | 54270301 | C | T | 0.560 | 0.051 | 0.006 | 7.81E-16 | *SSBP3* |
| Prominent T-wave | chr1:61429585:A:C | 4 | 60929585 | 61929585 | LV | 1 | 61429585 | C | A | 0.504 | 0.051 | 0.006 | 2.36E-16 | *NFIA* |
| Prominent T-wave | chr1:111920327:T:TCC | 5 | 111420327 | 112420327 | LV | 1 | 111920327 | TCC | T | 0.267 | -0.040 | 0.007 | 1.33E-08 | *KCND3* |
| Prominent T-wave | chr1:112017615:A:G | 5 | 111420327 | 112420327 | sec | 1 | 112017615 | G | A | 0.015 | -0.145 | 0.026 | 2.33E-08 | *LINC01750* |
| Prominent T-wave | chr1:156436589:C:G | 6 | 154410401 | 158443146 | LV | 1 | 156436589 | G | C | 0.599 | -0.039 | 0.006 | 1.47E-09 | *MIR9-1HG* |
| Prominent T-wave | chr1:228763381:A:G | 7 | 228263381 | 229263381 | LV | 1 | 228763381 | A | G | 0.558 | 0.036 | 0.006 | 7.67E-09 | *RNA5S15* |
| Prominent T-wave | chr2:36425673:G:T | 8 | 35925673 | 36925673 | LV | 2 | 36425673 | T | G | 0.429 | -0.039 | 0.006 | 3.34E-10 | *LOC124907753* |
| Prominent T-wave | chr2:178740015:A:G | 9 | 178272964 | 179388220 | LV | 2 | 178740015 | G | A | 0.046 | -0.114 | 0.015 | 4.93E-15 | *TTN* |
| Prominent T-wave | chr2:212498079:A:AAAC | 10 | 211998079 | 212998079 | LV | 2 | 212498079 | AAAC | A | 0.265 | -0.040 | 0.007 | 1.23E-08 | *ERBB4* |
| Prominent T-wave | chr3:38596503:C:T | 11 | 38096503 | 39096503 | LV | 3 | 38596503 | T | C | 0.976 | 0.150 | 0.023 | 3.61E-11 | *SCN5A* |
| Prominent T-wave | chr3:38618461:C:T | 11 | 38096503 | 39096503 | sec | 3 | 38618461 | C | T | 0.332 | -0.043 | 0.007 | 7.36E-11 | *SCN5A* |
| Prominent T-wave | chr4:23819105:A:G | 12 | 23319105 | 24319105 | LV | 4 | 23819105 | A | G | 0.247 | -0.047 | 0.007 | 5.83E-11 | *PPARGC1A* |
| Prominent T-wave | chr4:110680831:A:G | 13 | 110180831 | 111180831 | LV | 4 | 110680831 | G | A | 0.697 | -0.041 | 0.007 | 2.21E-09 | *PITX2* |
| Prominent T-wave | chr5:108884853:C:T | 14 | 108384853 | 109384853 | LV | 5 | 108884853 | T | C | 0.083 | -0.065 | 0.011 | 9.43E-09 | *FER* |
| Prominent T-wave | chr5:173217014:C:T | 15 | 172929097 | 174254791 | LV | 5 | 173217014 | C | T | 0.139 | -0.072 | 0.009 | 2.66E-15 | *NKX2-5* |
| Prominent T-wave | chr6:36679512:A:G | 16 | 36179512 | 37179512 | LV | 6 | 36679512 | G | A | 0.198 | -0.063 | 0.008 | 5.48E-16 | *CDKN1A* |
| Prominent T-wave | chr6:118333857:C:T | 17 | 117833857 | 118833857 | LV | 6 | 118333857 | T | C | 0.478 | -0.042 | 0.006 | 1.72E-11 | *SLC35F1* |
| Prominent T-wave | chr7:35410168:A:C | 18 | 34910168 | 35910168 | LV | 7 | 35410168 | A | C | 0.256 | 0.039 | 0.007 | 2.62E-08 | *LOC401324* |
| Prominent T-wave | chr7:116546187:A:G | 19 | 116046187 | 117046187 | LV | 7 | 116546187 | A | G | 0.591 | 0.036 | 0.006 | 7.12E-09 | *CAV1* |
| Prominent T-wave | chr8:70176782:C:T | 20 | 69676782 | 70676782 | LV | 8 | 70176782 | T | C | 0.897 | 0.060 | 0.010 | 3.66E-09 | *NCOA2* |
| Prominent T-wave | chr10:33348012:A:G | 21 | 32865363 | 33865363 | sec | 10 | 33348012 | A | G | 0.877 | 0.065 | 0.010 | 6.15E-11 | *NRP1* |
| Prominent T-wave | chr10:33365363:A:G | 21 | 32865363 | 33865363 | LV | 10 | 33365363 | G | A | 0.093 | 0.081 | 0.011 | 1.01E-13 | *NRP1* |
| Prominent T-wave | chr10:52452837:C:T | 22 | 51952837 | 52952837 | LV | 10 | 52452837 | T | C | 0.758 | 0.052 | 0.007 | 4.37E-13 | *LNCAROD* |
| Prominent T-wave | chr10:63629449:C:G | 23 | 63129449 | 64129449 | LV | 10 | 63629449 | G | C | 0.279 | -0.038 | 0.007 | 3.21E-08 | *LOC101929846* |
| Prominent T-wave | chr11:47324827:A:G | 24 | 46256027 | 49282797 | LV | 11 | 47324827 | G | A | 0.111 | 0.065 | 0.010 | 3.35E-11 | *MADD* |
| Prominent T-wave | chr11:47353377:C:G | 24 | 46256027 | 49282797 | sec | 11 | 47353377 | C | G | 0.138 | -0.058 | 0.009 | 1.06E-10 | *MYBPC3* |
| Prominent T-wave | chr12:65558128:C:T | 25 | 65058128 | 66058128 | LV | 12 | 65558128 | T | C | 0.829 | -0.054 | 0.008 | 2.10E-10 | *LOC105369808* |
| Prominent T-wave | chr12:114928864:A:T | 26 | 114428864 | 115428864 | LV | 12 | 114928864 | A | T | 0.723 | 0.070 | 0.007 | 1.09E-23 | *TBX3-AS1* |
| Prominent T-wave | chr13:50199654:C:T | 27 | 49699654 | 50699654 | LV | 13 | 50199654 | C | T | 0.477 | -0.047 | 0.006 | 5.18E-14 | *DLEU1* |
| Prominent T-wave | chr15:57962547:C:T | 28 | 57462547 | 58462547 | LV | 15 | 57962547 | T | C | 0.529 | 0.038 | 0.006 | 9.85E-10 | *ALDH1A2* |
| Prominent T-wave | chr16:11587842:A:G | 29 | 11087842 | 12087842 | LV | 16 | 11587842 | A | G | 0.307 | 0.040 | 0.007 | 1.65E-09 | *LITAF* |
| Prominent T-wave | chr16:58424541:C:T | 30 | 57924541 | 58924541 | LV | 16 | 58424541 | T | C | 0.700 | 0.050 | 0.007 | 1.24E-13 | *LINC02137* |
| Prominent T-wave | chr17:12643031:C:T | 31 | 12143031 | 13143031 | LV | 17 | 12643031 | T | C | 0.460 | -0.043 | 0.006 | 6.69E-12 | *LINC00670* |
| Prominent T-wave | chr17:18160127:C:T | 32 | 16371475 | 19400300 | LV | 17 | 18160127 | T | C | 0.607 | 0.035 | 0.006 | 4.43E-08 | *MYO15A* |
| Prominent T-wave | chr18:35092872:A:G | 33 | 34592872 | 35592872 | LV | 18 | 35092872 | G | A | 0.688 | -0.039 | 0.007 | 4.38E-09 | *MAPRE2* |
| Prominent T-wave | chr18:44869650:A:G | 34 | 44369650 | 45369650 | LV | 18 | 44869650 | A | G | 0.449 | -0.037 | 0.006 | 2.04E-09 | *SETBP1* |
| Prominent T-wave | chr19:46346189:A:G | 35 | 45846189 | 46846189 | LV | 19 | 46346189 | A | G | 0.308 | 0.040 | 0.007 | 3.15E-09 | *PPP5C* |
| Wide-QRS | chr2:36875106:A:G | 1 | 36375106 | 37375106 | LV | 2 | 36875106 | A | G | 0.441 | 0.035 | 0.006 | 2.73E-08 | *STRN* |
| Wide-QRS | chr2:178975161:A:G | 2 | 178475161 | 179475161 | LV | 2 | 178975161 | G | A | 0.037 | 0.105 | 0.016 | 1.06E-10 | *CCDC141* |
| Wide-QRS | chr3:38562004:G:GGGGCACACAGAGT | 3 | 38233833 | 39233833 | sec | 3 | 38562004 | GGGGCACACAGAGT | G | 0.178 | 0.040 | 0.008 | 7.74E-07 | *SCN5A* |
| Wide-QRS | chr3:38642906:A:T | 3 | 38233833 | 39233833 | sec | 3 | 38642906 | A | T | 0.977 | 0.129 | 0.023 | 2.12E-08 | *SCN5A* |
| Wide-QRS | chr3:38733833:C:G | 3 | 38233833 | 39233833 | LV | 3 | 38733833 | C | G | 0.502 | -0.035 | 0.006 | 1.57E-08 | *SCN10A* |
| Wide-QRS | chr3:149578632:A:C | 4 | 149078632 | 150078632 | LV | 3 | 149578632 | A | C | 0.077 | 0.066 | 0.012 | 1.36E-08 | *WWTR1* |
| Wide-QRS | chr3:172056811:C:G | 5 | 171556811 | 172556811 | LV | 3 | 172056811 | G | C | 0.400 | 0.042 | 0.006 | 6.57E-11 | *FNDC3B* |
| Wide-QRS | chr4:113507558:C:T | 6 | 113007558 | 114007558 | LV | 4 | 113507558 | C | T | 0.255 | -0.039 | 0.007 | 4.95E-08 | *CAMK2D* |
| Wide-QRS | chr5:173047352:C:T | 7 | 172929097 | 174254791 | sec | 5 | 173047352 | C | T | 0.533 | -0.032 | 0.006 | 3.13E-07 | *CREBRF* |
| Wide-QRS | chr5:173217014:C:T | 7 | 172929097 | 174254791 | LV | 5 | 173217014 | C | T | 0.139 | 0.053 | 0.009 | 4.74E-09 | *NKX2-5* |
| Wide-QRS | chr6:36679512:A:G | 8 | 36179512 | 37179512 | LV | 6 | 36679512 | G | A | 0.198 | 0.066 | 0.008 | 2.20E-17 | *CDKN1A* |
| Wide-QRS | chr7:46595000:C:G | 9 | 46095000 | 47095000 | LV | 7 | 46595000 | C | G | 0.556 | -0.038 | 0.006 | 2.04E-09 | *LOC730338* |
| Wide-QRS | chr8:11922131:A:G | 10 | 8347157 | 12087843 | LV | 8 | 11922131 | A | G | 0.289 | -0.048 | 0.007 | 2.13E-12 | *1122STRN7* |
| Wide-QRS | chr10:90933846:C:T | 11 | 90433846 | 91433846 | LV | 10 | 90933846 | T | C | 0.313 | 0.038 | 0.007 | 1.14E-08 | *ANKRD1* |
| Wide-QRS | chr12:24507028:A:G | 12 | 22459145 | 25636225 | LV | 12 | 24507028 | G | A | 0.541 | 0.052 | 0.006 | 1.62E-16 | *SOX5* |
| Wide-QRS | chr13:73935209:A:G | 13 | 73435209 | 74435209 | LV | 13 | 73935209 | G | A | 0.367 | -0.060 | 0.006 | 3.44E-20 | *KLF12* |
| Wide-QRS | chr14:23042832:A:G | 14 | 22935779 | 23935779 | sec | 14 | 23042832 | G | A | 0.013 | -0.142 | 0.027 | 1.25E-07 | *PSMB11* |
| Wide-QRS | chr14:23435779:C:T | 14 | 22935779 | 23935779 | LV | 14 | 23435779 | C | T | 0.013 | -0.155 | 0.027 | 1.01E-08 | *MYH7* |
| Wide-QRS | chr16:58551465:A:C | 15 | 58051465 | 59051465 | LV | 16 | 58551465 | C | A | 0.680 | -0.038 | 0.007 | 2.20E-08 | *CNOT1* |
| Wide-QRS | chr17:55310516:A:T | 16 | 54810516 | 55810516 | LV | 17 | 55310516 | T | A | 0.329 | -0.037 | 0.007 | 1.69E-08 | *HLF* |
| Wide-QRS | chr18:44859921:C:T | 17 | 44359921 | 45359921 | LV | 18 | 44859921 | C | T | 0.407 | 0.051 | 0.006 | 5.22E-16 | *SETBP1* |

GWAS, genome wide association analyses. SNV, single-nucleotide variant. LV, lead variant. Sec, secondary conditionally independent variant. Chr, chromosome. BP, base position. MAF, minor allele frequency. SE, standard error. PoPS, polygenic priority scores. Genome wide significant variants were defined by $P < 5 \times 10-8$.

**Supplementary Table 11. Genetic correlation between ECG phenotype scores and ECG intervals**

| Test | Total Observed Scale genetic covariance | Mean z1*z2 | Intercept | Genetic correlation | Z-score | P-Value |
| --- | --- | --- | --- | --- | --- | --- |
| Deep S-wave phenotype vs PR interval | 0.02 | 0.05 | 0.007 | 0.12 | 2.46 | 0.01 |
| Deep S-wave phenotype vs QRS duration | 0.047 | 0.15 | 0.04 | 0.37 | 6.29 | **< 0.001** |
| Deep S-wave phenotype vs QT interval | 0.01 | 0.01 | -0.003 | 0.07 | 1.21 | 0.23 |
| Ventricular heterogeneity phenotype vs PR interval | -0.017 | -0.04 | 0.0002 | -0.14 | -3.07 | **0.002** |
| Ventricular heterogeneity phenotype vs QRS duration | -0.001 | 0.03 | 0.03 | -0.01 | -0.16 | 0.87 |
| Ventricular heterogeneity phenotype vs QT interval | 0.04 | 0.16 | 0.08 | 0.27 | 5.85 | **< 0.001** |
| Prominent T-wave phenotype vs PR interval | -0.002 | -0.004 | -0.002 | -0.01 | -0.21 | 0.84 |
| Prominent T-wave phenotype vs QRS duration | -0.057 | -0.21 | -0.08 | -0.4 | -8.32 | **< 0.001** |
| Prominent T-wave phenotype vs QT interval | -0.05 | -0.16 | -0.06 | -0.26 | -5.25 | **< 0.001** |
| Wide-QRS phenotype vs PR interval | 0.003 | 0.01 | 0.004 | 0.03 | 0.51 | 0.61 |
| Wide-QRS phenotype vs QRS duration | 0.05 | 0.18 | 0.07 | 0.47 | 8.76 | **< 0.001** |
| Wide-QRS phenotype vs QT interval | 0.002 | -0.024 | -0.02 | 0.001 | 0.03 | 0.98 |

Bold indicates P-Value < 0.001

**Supplementary Table 12. GWAS catalog results for lead, secondary variants and variants in LD (r2 > 0.1)**

| Phenotype | SNV | Rsid | PMID | Disease / Trait | P-Value |
|---|---|---|---|---|---|
| Deep S-wave | 1:3345694:C:T | rs7544315 | 38036550 | Left ventricular end diastole inferoseptal wall thickness | 4E-13 |
| Deep S-wave | 10:110816937:C:T | rs10749053 | 29892015 | Atrial fibrillation | 2E-7 |
| Deep S-wave | 10:110816937:C:T | rs10749053 | 30061737 | Atrial fibrillation | 1E-8 |
| Deep S-wave | 10:110816937:C:T | rs10749053 | 39537608 | Atrial fibrillation (MTAG) | 3E-8 |
| Deep S-wave | 10:110816937:C:T | rs10749053 | 40050429 | Atrial fibrillation | 5E-17 |
| Deep S-wave | 10:110816937:C:T | rs10749053 | 36653681 | Atrial fibrillation | 7E-10 |
| Deep S-wave | 10:110816937:C:T | rs10749053 | 36050321 | QRS duration | 2E-10 |
| Deep S-wave | 10:110816937:C:T | rs10749053 | 36180795 | Cardioembolic stroke (MTAG) | 6E-9 |
| Deep S-wave | 10:110816937:C:T | rs10749053 | 37105979 | ECG latent space | 3E-13 |
| Deep S-wave | 10:110816937:C:T | rs10749053 | 35872910 | Atrial fibrillation (MTAG) | 2E-9 |
| Deep S-wave | 10:110816937:C:T | rs10749053 | 39537608 | Atrial fibrillation (MTAG) | 3E-8 |
| Deep S-wave | 10:110816937:C:T | rs10749053 | 29892015 | Atrial fibrillation | 2E-7 |
| Deep S-wave | 10:110816937:C:T | rs10749053 | 30061737 | Atrial fibrillation | 1E-8 |
| Deep S-wave | 10:110816937:C:T | rs10749053 | 37105979 | ECG latent space | 3E-13 |
| Deep S-wave | 10:110816937:C:T | rs10749053 | 40050429 | Atrial fibrillation | 5E-17 |
| Deep S-wave | 10:110816937:C:T | rs10749053 | 36050321 | QRS duration | 2E-10 |
| Deep S-wave | 10:110816937:C:T | rs10749053 | 36653681 | Atrial fibrillation | 7E-10 |
| Deep S-wave | 10:110816937:C:T | rs10749053 | 36180795 | Cardioembolic stroke (MTAG) | 6E-9 |
| Deep S-wave | 10:110816937:C:T | rs10749053 | 35872910 | Atrial fibrillation (MTAG) | 2E-9 |
| Deep S-wave | 10:33345034:C:T | rs4934599 | 38507016 | R start and S end in voltage difference in lead aVF | 3E-10 |
| Deep S-wave | 10:52464217:A:G | rs1733724 | 32916098 | Electrocardiogram morphology (amplitude at temporal datapoints) | 2E-18 |
| Deep S-wave | 10:52464217:A:G | rs1733724 | 38507016 | R start and S end in voltage difference in lead II | 3E-10 |
| Deep S-wave | 10:52464217:A:G | rs1733724 | 27577874 | QRS duration | 7E-8 |
| Deep S-wave | 10:52464217:A:G | rs1733724 | 27659466 | QRS complex (Cornell) | 2E-14 |
| Deep S-wave | 10:52464217:A:G | rs1733724 | 27659466 | QRS duration | 4E-8 |
| Deep S-wave | 10:52464217:A:G | rs1733724 | 20062063 | Electrocardiographic traits | 7E-8 |
| Deep S-wave | 10:52464217:A:G | rs1733724 | 36050321 | QRS duration | 4E-26 |
| Deep S-wave | 10:52464217:A:G | rs1733724 | 21076409 | QRS duration | 3E-8 |
| Deep S-wave | 10:52464217:A:G | rs1733724 | 31217584 | QRS duration | 1E-6 |
| Deep S-wave | 10:52464217:A:G | rs1733724 | 27577874 | QRS duration | 1E-7 |
| Deep S-wave | 10:52464217:A:G | rs1733724 | 27659466 | QRS complex (12-leadsum) | 3E-6 |
| Deep S-wave | 10:52464217:A:G | rs1733724 | 32916098 | Electrocardiogram morphology (amplitude at temporal datapoints) | 2E-20 |
| Deep S-wave | 10:90927368:C:G | rs7909942 | 34338756 | Left atrial maximum volume | 4E-8 |
| Deep S-wave | 11:2463573:C:T | rs2074238 | 32916098 | Electrocardiogram morphology (amplitude at temporal datapoints) | 2E-67 |
| Deep S-wave | 11:2463573:C:T | rs2074238 | 31607149 | T wave morphology restitution during exercise (MTAG) | 7E-34 |
| Deep S-wave | 11:2463573:C:T | rs2074238 | 31607149 | T wave morphology restitution during recovery from exercise | 1E-59 |
| Deep S-wave | 11:2463573:C:T | rs2074238 | 29874175 | QT interval | 8E-130 |
| Deep S-wave | 11:2463573:C:T | rs2074238 | 31217584 | QT interval | 2E-12 |
| Deep S-wave | 11:2463573:C:T | rs2074238 | 36050321 | QT interval | 4E-400 |
| Deep S-wave | 11:2463573:C:T | rs2074238 | 31607149 | T wave morphology restitution during recovery from exercise (MTAG) | 5E-58 |
| Deep S-wave | 11:2463573:C:T | rs2074238 | 38507016 | T amplitude of combined wave in lead V1 | 3E-10 |
| Deep S-wave | 11:2463573:C:T | rs2074238 | 38180560 | 12-lead ECG morphology phenotype | 9E-12 |
| Deep S-wave | 11:2463573:C:T | rs2074238 | 34274964 | QT interval | 1E-106 |
| Deep S-wave | 11:2463573:C:T | rs2074238 | 32527199 | QT dynamics during exercise | 6E-13 |
| Deep S-wave | 11:2463573:C:T | rs2074238 | 38507016 | T amplitude of combined wave in lead V2 | 3E-10 |
| Deep S-wave | 11:2463573:C:T | rs2074238 | 32527199 | QT dynamics during exercise | 3E-9 |
| Deep S-wave | 11:2463573:C:T | rs2074238 | 30679814 | QT interval | 7E-28 |
| Deep S-wave | 11:2463573:C:T | rs2074238 | 19305408 | QT interval | 3E-17 |
| Deep S-wave | 11:2463573:C:T | rs2074238 | 37105979 | ECG cardiac MRI latent space | 2E-63 |
| Deep S-wave | 11:2463573:C:T | rs2074238 | 38507016 | T amplitude of combined wave in lead V3 | 3E-10 |
| Deep S-wave | 11:2463573:C:T | rs2074238 | 35389749 | QTc interval | 1E-117 |
| Deep S-wave | 11:2463573:C:T | rs2074238 | 38507016 | T amplitude of combined wave in lead V4 | 3E-10 |
| Deep S-wave | 11:2463573:C:T | rs2074238 | 37105979 | ECG latent space | 2E-75 |
| Deep S-wave | 11:2463573:C:T | rs2074238 | 24952745 | QT interval | 2E-28 |
| Deep S-wave | 11:2463573:C:T | rs2074238 | 36050321 | JT interval | 6E-400 |
| Deep S-wave | 12:114924125:A:G | rs7487962 | 38507016 | R peak area in lead V4 | 3E-10 |
| Deep S-wave | 12:114924125:A:G | rs7487962 | 39966646 | Hypertrophic cardiomyopathy (MTAG) | 2E-15 |
| Deep S-wave | 12:114924125:A:G | rs7487962 | 38507016 | R and S amplitude difference in lead III | 3E-10 |
| Deep S-wave | 12:114924125:A:G | rs7487962 | 38507016 | S and T amplitude difference lead V4 | 3E-10 |
| Deep S-wave | 13:50243690:C:T | rs2812197 | 27386562 | Multiple sclerosis | 3E-10 |
| Deep S-wave | 13:50243690:C:T | rs2812197 | 36918541 | Spatial QRS-T angle | 1E-12 |
| Deep S-wave | 18:22079043:A:G | rs9966969 | 33532862 | Myocardial infarction | 5E-6 |
| Deep S-wave | 18:35090057:C:T | rs476348 | 32916098 | Electrocardiogram morphology (amplitude at temporal datapoints) | 1E-9 |
| Deep S-wave | 18:35090057:C:T | rs476348 | 35210625 | Brugada syndrome | 3E-9 |
| Deep S-wave | 18:35090057:C:T | rs476348 | 37105979 | ECG latent space | 2E-10 |
| Deep S-wave | 18:35090057:C:T | rs476348 | 38747976 | Brugada syndrome | 6E-11 |
| Deep S-wave | 18:35090057:C:T | rs476348 | 38036550 | Left ventricular end systole anterospetal wall thickness | 6E-16 |
| Deep S-wave | 18:35090057:C:T | rs476348 | 37105979 | ECG cardiac MRI latent space | 2E-10 |
| Deep S-wave | 18:35090057:C:T | rs476348 | 32916098 | Electrocardiogram morphology (amplitude at temporal datapoints) | 5E-10 |
| Deep S-wave | 18:35090057:C:T | rs476348 | 38036550 | Left ventricular end systole anterospetal wall thickness | 6E-16 |
| Deep S-wave | 18:35090057:C:T | rs476348 | 38747976 | Brugada syndrome | 6E-11 |
| Deep S-wave | 18:35090057:C:T | rs476348 | 37105979 | ECG cardiac MRI latent space | 2E-10 |
| Deep S-wave | 18:35090057:C:T | rs476348 | 37105979 | ECG latent space | 2E-10 |
| Deep S-wave | 18:35090057:C:T | rs476348 | 35210625 | Brugada syndrome | 3E-9 |
| Deep S-wave | 2:105488399:C:T | rs13006682 | 32439900 | PR interval | 7E-14 |
| Deep S-wave | 2:105488399:C:T | rs13006682 | 32439900 | PR interval | 2E-11 |
| Deep S-wave | 2:105488399:C:T | rs13006682 | 32439900 | PR interval | 2E-11 |
| Deep S-wave | 2:105488399:C:T | rs13006682 | 32439900 | PR interval | 7E-14 |
| Deep S-wave | 2:178740015:A:G | rs1883084 | 36050321 | JT interval | 6E-35 |
| Deep S-wave | 2:40533143:C:T | rs17026155 | 22726844 | QT interval | 8E-14 |
| Deep S-wave | 2:41929038:C:T | rs11686556 | 36050321 | QRS duration | 3E-9 |
| Deep S-wave | 2:54666906:C:T | rs907135 | 37500982 | Bone mineral density mean | 9E-9 |
| Deep S-wave | 2:54666906:C:T | rs907135 | 37500982 | Bone mineral density mean | 9E-9 |
| Deep S-wave | 2:54666906:C:T | rs907135 | 38507016 | S and T amplitude difference lead V3 | 3E-10 |
| Deep S-wave | 20:35206575:A:G | rs6060308 | 34021172 | Hip circumference adjusted for BMI | 9E-9 |
| Deep S-wave | 20:35206575:A:G | rs6060308 | 37277458 | Multi-trait sex score | 5E-12 |
| Deep S-wave | 20:35206575:A:G | rs6060308 | 31761296 | Appendicular lean mass | 2E-14 |
| Deep S-wave | 20:35206575:A:G | rs6060308 | 30038396 | Educational attainment (years of education) | 2E-9 |
| Deep S-wave | 20:35206575:A:G | rs6060308 | 30038396 | Educational attainment (MTAG) | 2E-10 |
| Deep S-wave | 20:35206575:A:G | rs6060308 | 31761296 | Appendicular lean mass | 2E-14 |
| Deep S-wave | 20:35206575:A:G | rs6060308 | 34021172 | Hip circumference adjusted for BMI | 9E-9 |
| Deep S-wave | 20:35206575:A:G | rs6060308 | 30038396 | Educational attainment (MTAG) | 2E-10 |
| Deep S-wave | 20:35206575:A:G | rs6060308 | 30038396 | Educational attainment (years of education) | 2E-9 |
| Deep S-wave | 20:35206575:A:G | rs6060308 | 37277458 | Multi-trait sex score | 5E-12 |
| Deep S-wave | 20:35206575:A:G | rs6060308 | 39024449 | Pulmonary heart disease (PheCode 415) | 3E-15 |
| Deep S-wave | 3:184723075:C:T | rs9833109 | 30573740 | Male-pattern baldness | 2E-8 |
| Deep S-wave | 3:184723075:C:T | rs9833109 | 33692830 | Facial morphology traits (59 NSCL/P endophenotypic segments) | 2E-8 |
| Deep S-wave | 3:184723075:C:T | rs9833109 | 35680011 | Mortality in COVID-19 | 7E-6 |
| Deep S-wave | 3:38605556:C:T | rs11711602 | 38180560 | 12-lead ECG morphology phenotype | 1E-11 |
| Deep S-wave | 3:38742538:C:T | rs6599250 | 30046033 | PR interval | 4E-242 |
| Deep S-wave | 3:38742538:C:T | rs6599250 | 30046033 | PR interval | 4E-242 |
| Deep S-wave | 3:53248974:C:T | rs62256002 | 32916098 | Electrocardiogram morphology (amplitude at temporal datapoints) | 7E-22 |
| Deep S-wave | 3:53248974:C:T | rs62256002 | 37105979 | ECG latent space | 4E-13 |
| Deep S-wave | 3:53248974:C:T | rs62256002 | 32916098 | Electrocardiogram morphology (amplitude at temporal datapoints) | 7E-14 |
| Deep S-wave | 3:53248974:C:T | rs62256002 | 37105979 | ECG latent space | 4E-13 |
| Deep S-wave | 5:173216465:G:GC | rs35713012 | 27798624 | Resting heart rate | 4E-16 |
| Deep S-wave | 6:36679512:A:G | rs3176326 | 39024449 | Atrial flutter (PheCode 427.22) | 1E-15 |
| Deep S-wave | 6:36679512:A:G | rs3176326 | 39024449 | Congestive heart failure (CHF) NOS (PheCode 428.1) | 3E-25 |
| Deep S-wave | 6:36679512:A:G | rs3176326 | 39024449 | pro-brain natriuretic peptide (proBNP, mean, inv-norm transformed) | 7E-12 |
| Deep S-wave | 6:36679512:A:G | rs3176326 | 39024449 | pro-brain natriuretic peptide (proBNP, minimum, inv-norm transformed) | 3E-15 |
| Deep S-wave | 6:36679512:A:G | rs3176326 | 39966646 | Hypertrophic cardiomyopathy | 3E-24 |
| Deep S-wave | 6:36679512:A:G | rs3176326 | 36050321 | QT interval | 9E-9 |
| Deep S-wave | 6:36679512:A:G | rs3176326 | 39024449 | Cardiomyopathy (PheCode 425) | 2E-23 |
| Deep S-wave | 6:36679512:A:G | rs3176326 | 36918541 | Frontal QRS-T angle | 3E-18 |
| Deep S-wave | 6:36679512:A:G | rs3176326 | 39966646 | Hypertrophic cardiomyopathy (sarcomere-negative) | 3E-20 |

| | | | | | |
|---|---|---|---|---|---|
| Deep S-wave | 6:36679512:A:G | rs3176326 | 37105979 | Cardiac MRI latent space | 1E-15 |
| Deep S-wave | 6:36679512:A:G | rs3176326 | 37429843 | Heart failure | 3E-22 |
| Deep S-wave | 6:36679512:A:G | rs3176326 | 39966646 | Hypertrophic cardiomyopathy (MTAG) | 9E-45 |
| Deep S-wave | 6:36679512:A:G | rs3176326 | 39024449 | Heart failure with reduced EF [Systolic or combined heart failure] (PheCode 428.3) | 7E-34 |
| Deep S-wave | 6:36679512:A:G | rs3176326 | 30679814 | QRS duration | 4E-25 |
| Deep S-wave | 6:36679512:A:G | rs3176326 | 35872910 | Atrial fibrillation (MTAG) | 5E-14 |
| Deep S-wave | 6:36679512:A:G | rs3176326 | 36050321 | JT interval | 4E-81 |
| Deep S-wave | 6:36679512:A:G | rs3176326 | 39024449 | Congestive heart failure; nonhypertensive (PheCode 428) | 7E-29 |
| Deep S-wave | 6:36679512:A:G | rs3176326 | 33495597 | Hypertrophic cardiomyopathy (sarcomere negative) | 1E-8 |
| Deep S-wave | 6:36679512:A:G | rs3176326 | 39024449 | Atrial fibrillation (PheCode 427.21) | 2E-31 |
| Deep S-wave | 6:36679512:A:G | rs3176326 | 36050321 | QRS duration | 3E-173 |
| Deep S-wave | 6:36679512:A:G | rs3176326 | 40645996 | Atrial fibrillation | 1E-68 |
| Deep S-wave | 6:36679512:A:G | rs3176326 | 39024449 | Atrial fibrillation and flutter (PheCode 427.2) | 3E-33 |
| Deep S-wave | 6:36679512:A:G | rs3176326 | 39024449 | Primary/intrinsic cardiomyopathies (PheCode 425.1) | 3E-28 |
| Deep S-wave | 6:36679512:A:G | rs3176326 | 40195560 | Heart failure | 4E-57 |
| Deep S-wave | 6:36679512:A:G | rs3176326 | 32602732 | Electrocardiographic traits (multivariate) | 1E-11 |
| Deep S-wave | 6:36679512:A:G | rs3176326 | 39024449 | Primary/intrinsic cardiomyopathies (PheCode 425.1) | 2E-24 |
| Deep S-wave | 6:36679512:A:G | rs3176326 | 39024449 | Premature beats (PheCode 427.6) | 2E-18 |
| Deep S-wave | 6:36679512:A:G | rs3176326 | 39572784 | Dilated cardiomyopathy (MTAG) | 3E-19 |
| Deep S-wave | 6:36679512:A:G | rs3176326 | 37105979 | ECG cardiac MRI latent space | 3E-65 |
| Deep S-wave | 6:36679512:A:G | rs3176326 | 40050429 | Atrial fibrillation | 1E-34 |
| Deep S-wave | 6:36679512:A:G | rs3176326 | 36653681 | Atrial fibrillation | 7E-20 |
| Deep S-wave | 6:36679512:A:G | rs3176326 | 39024449 | pro-brain natriuretic peptide (proBNP, minimum, inv-norm transformed) | 1E-14 |
| Deep S-wave | 6:36679512:A:G | rs3176326 | 39024449 | Congestive heart failure; nonhypertensive (PheCode 428) | 2E-33 |
| Deep S-wave | 6:36679512:A:G | rs3176326 | 39024449 | Heart failure with reduced EF [Systolic or combined heart failure] (PheCode 428.3) | 7E-34 |
| Deep S-wave | 6:36679512:A:G | rs3176326 | 39024449 | Atrial fibrillation and flutter (PheCode 427.2) | 2E-22 |
| Deep S-wave | 6:36679512:A:G | rs3176326 | 39024449 | Atrial fibrillation (PheCode 427.21) | 1E-22 |
| Deep S-wave | 6:36679512:A:G | rs3176326 | 35872910 | Cardioembolic stroke (MTAG) | 5E-13 |
| Deep S-wave | 6:36679512:A:G | rs3176326 | 39024449 | Premature beats (PheCode 427.6) | 3E-20 |
| Deep S-wave | 6:36679512:A:G | rs3176326 | 39537608 | Atrial fibrillation (MTAG) | 5E-13 |
| Deep S-wave | 6:36679512:A:G | rs3176326 | 30061737 | Atrial fibrillation | 1E-13 |
| Deep S-wave | 6:36679512:A:G | rs3176326 | 32439900 | PR interval | 1E-12 |
| Deep S-wave | 6:36679512:A:G | rs3176326 | 39024449 | Cardiomyopathy (PheCode 425) | 3E-27 |
| Deep S-wave | 6:36679512:A:G | rs3176326 | 33495597 | Hypertrophic cardiomyopathy | 2E-11 |
| Deep S-wave | 6:36679512:A:G | rs3176326 | 31251759 | QRS duration | 2E-19 |
| Deep S-wave | 6:36679512:A:G | rs3176326 | 39024449 | Congestive heart failure (CHF) NOS (PheCode 428.1) | 1E-25 |
| Deep S-wave | 6:36679512:A:G | rs3176326 | 29892015 | Atrial fibrillation | 8E-11 |
| Deep S-wave | 6:36679512:A:G | rs3176326 | 39024449 | Cardiac defibrillator in situ (PheCode 426.92) | 1E-18 |
| Deep S-wave | 6:36679512:A:G | rs3176326 | 37105979 | ECG latent space | 3E-54 |
| Deep S-wave | 6:36679512:A:G | rs3176326 | 39543113 | End-diastolic bi-ventricular shape (principal component 3) | 1E-8 |
| Deep S-wave | 6:36679512:A:G | rs3176326 | 39537608 | Atrial fibrillation (MTAG) | 5E-13 |
| Deep S-wave | 6:36679512:A:G | rs3176326 | 40645996 | Atrial fibrillation | 1E-68 |
| Deep S-wave | 6:36679512:A:G | rs3176326 | 29892015 | Atrial fibrillation | 8E-11 |
| Deep S-wave | 6:36679512:A:G | rs3176326 | 30679814 | QRS duration | 4E-25 |
| Deep S-wave | 6:36679512:A:G | rs3176326 | 30061737 | Atrial fibrillation | 1E-13 |
| Deep S-wave | 6:36679512:A:G | rs3176326 | 33495597 | Hypertrophic cardiomyopathy | 2E-11 |
| Deep S-wave | 6:36679512:A:G | rs3176326 | 33495597 | Hypertrophic cardiomyopathy (sarcomere negative) | 1E-8 |
| Deep S-wave | 6:36679512:A:G | rs3176326 | 31251759 | QRS duration | 2E-19 |
| Deep S-wave | 6:36679512:A:G | rs3176326 | 39024449 | pro-brain natriuretic peptide (proBNP, minimum, inv-norm transformed) | 1E-14 |
| Deep S-wave | 6:36679512:A:G | rs3176326 | 37429843 | Heart failure | 3E-22 |
| Deep S-wave | 6:36679512:A:G | rs3176326 | 39024449 | Atrial fibrillation and flutter (PheCode 427.2) | 3E-33 |
| Deep S-wave | 6:36679512:A:G | rs3176326 | 39024449 | Atrial flutter (PheCode 427.22) | 1E-15 |
| Deep S-wave | 6:36679512:A:G | rs3176326 | 39024449 | Cardiomyopathy (PheCode 425) | 2E-23 |
| Deep S-wave | 6:36679512:A:G | rs3176326 | 39024449 | Primary/intrinsic cardiomyopathies (PheCode 425.1) | 2E-24 |
| Deep S-wave | 6:36679512:A:G | rs3176326 | 39024449 | Congestive heart failure; nonhypertensive (PheCode 428) | 2E-33 |
| Deep S-wave | 6:36679512:A:G | rs3176326 | 39024449 | Congestive heart failure (CHF) NOS (PheCode 428.1) | 1E-25 |
| Deep S-wave | 6:36679512:A:G | rs3176326 | 39024449 | Heart failure with reduced EF [Systolic or combined heart failure] (PheCode 428.3) | 7E-34 |
| Deep S-wave | 6:36679512:A:G | rs3176326 | 39024449 | Atrial fibrillation (PheCode 427.21) | 2E-31 |
| Deep S-wave | 6:36679512:A:G | rs3176326 | 39024449 | Premature beats (PheCode 427.6) | 2E-18 |
| Deep S-wave | 6:36679512:A:G | rs3176326 | 32439900 | PR interval | 1E-12 |
| Deep S-wave | 6:36679512:A:G | rs3176326 | 32602732 | Electrocardiographic traits (multivariate) | 1E-11 |
| Deep S-wave | 6:36679512:A:G | rs3176326 | 37105979 | ECG cardiac MRI latent space | 3E-65 |
| Deep S-wave | 6:36679512:A:G | rs3176326 | 37105979 | Cardiac MRI latent space | 1E-15 |
| Deep S-wave | 6:36679512:A:G | rs3176326 | 37105979 | ECG latent space | 3E-54 |
| Deep S-wave | 6:36679512:A:G | rs3176326 | 40050429 | Atrial fibrillation | 1E-34 |
| Deep S-wave | 6:36679512:A:G | rs3176326 | 40195560 | Heart failure | 4E-57 |
| Deep S-wave | 6:36679512:A:G | rs3176326 | 36918541 | Frontal QRS-T angle | 3E-18 |
| Deep S-wave | 6:36679512:A:G | rs3176326 | 36050321 | QRS duration | 3E-173 |
| Deep S-wave | 6:36679512:A:G | rs3176326 | 36653681 | Atrial fibrillation | 7E-20 |
| Deep S-wave | 6:36679512:A:G | rs3176326 | 36050321 | QT interval | 9E-9 |
| Deep S-wave | 6:36679512:A:G | rs3176326 | 36050321 | JT interval | 4E-81 |
| Deep S-wave | 6:36679512:A:G | rs3176326 | 35872910 | Cardioembolic stroke (MTAG) | 5E-13 |
| Deep S-wave | 6:36679512:A:G | rs3176326 | 35872910 | Atrial fibrillation (MTAG) | 5E-14 |
| Deep S-wave | 6:36679512:A:G | rs3176326 | 39543113 | End-diastolic bi-ventricular shape (principal component 3) | 1E-8 |
| Deep S-wave | 6:36679512:A:G | rs3176326 | 39572784 | Dilated cardiomyopathy (MTAG) | 3E-19 |
| Deep S-wave | 6:36679512:A:G | rs3176326 | 39024449 | Heart failure with reduced EF [Systolic or combined heart failure] (PheCode 428.3) | 7E-34 |
| Deep S-wave | 6:36679512:A:G | rs3176326 | 39024449 | Congestive heart failure; nonhypertensive (PheCode 428) | 7E-29 |
| Deep S-wave | 6:36679512:A:G | rs3176326 | 39024449 | Congestive heart failure (CHF) NOS (PheCode 428.1) | 3E-25 |
| Deep S-wave | 6:36679512:A:G | rs3176326 | 39024449 | Premature beats (PheCode 427.6) | 3E-20 |
| Deep S-wave | 6:36679512:A:G | rs3176326 | 39024449 | pro-brain natriuretic peptide (proBNP, mean, inv-norm transformed) | 7E-12 |
| Deep S-wave | 6:36679512:A:G | rs3176326 | 39024449 | pro-brain natriuretic peptide (proBNP, minimum, inv-norm transformed) | 3E-15 |
| Deep S-wave | 6:36679512:A:G | rs3176326 | 39024449 | Cardiomyopathy (PheCode 425) | 3E-27 |
| Deep S-wave | 6:36679512:A:G | rs3176326 | 39024449 | Primary/intrinsic cardiomyopathies (PheCode 425.1) | 3E-28 |
| Deep S-wave | 6:36679512:A:G | rs3176326 | 39024449 | Cardiac defibrillator in situ (PheCode 426.92) | 1E-18 |
| Deep S-wave | 6:36679512:A:G | rs3176326 | 39024449 | Atrial fibrillation and flutter (PheCode 427.2) | 2E-22 |
| Deep S-wave | 6:36679512:A:G | rs3176326 | 39024449 | Atrial fibrillation (PheCode 427.21) | 1E-22 |
| Deep S-wave | 6:36679512:A:G | rs3176326 | 39966646 | Hypertrophic cardiomyopathy | 3E-24 |
| Deep S-wave | 6:36679512:A:G | rs3176326 | 39966646 | Hypertrophic cardiomyopathy (MTAG) | 9E-45 |
| Deep S-wave | 6:36679512:A:G | rs3176326 | 39966646 | Hypertrophic cardiomyopathy (sarcomere-negative) | 3E-20 |
| Deep S-wave | 6:7520632:A:AACT | rs10689574 | 38689001 | Systolic blood pressure | 6E-6 |
| Deep S-wave | 7:46597651:C:T | rs12673771 | 36224396 | Height | 9E-18 |
| Deep S-wave | 7:46597651:C:T | rs12673771 | 36224396 | Height | 9E-18 |
| Deep S-wave | 7:46597651:C:T | rs12673771 | 27659466 | QRS duration | 5E-9 |
| Deep S-wave | 8:105648431:C:T | rs111949244 | 39789286 | VEGFA protein levels | 2E-15 |
| Deep S-wave | 8:8684610:C:T | rs71537846 | 35278270 | Supranormal left ventricular ejection fraction | 2E-8 |
| Ventricular heterogeneity | 1:168718274:C:T | rs607484 | 32386560 | TPE interval (resting) | 3E-8 |
| Ventricular heterogeneity | 1:168718274:C:T | rs607484 | 39528825 | Dermatopontin levels | 2E-87 |
| Ventricular heterogeneity | 1:168718274:C:T | rs607484 | 32386560 | TPE interval (resting) | 3E-8 |
| Ventricular heterogeneity | 1:168718274:C:T | rs607484 | 39528825 | Dermatopontin levels | 2E-87 |
| Ventricular heterogeneity | 1:40785289:C:T | rs116015634 | 32916098 | Electrocardiogram morphology (amplitude at temporal datapoints) | 3E-15 |
| Ventricular heterogeneity | 1:40785289:C:T | rs116015634 | 32527199 | QT dynamics during exercise | 2E-8 |
| Ventricular heterogeneity | 1:40785289:C:T | rs116015634 | 37105979 | ECG latent space | 1E-23 |
| Ventricular heterogeneity | 1:40785289:C:T | rs116015634 | 38180560 | 12-lead ECG morphology phenotype | 4E-11 |
| Ventricular heterogeneity | 1:40785289:C:T | rs116015634 | 36050321 | QT interval | 2E-55 |
| Ventricular heterogeneity | 1:40785289:C:T | rs116015634 | 36050321 | JT interval | 2E-48 |
| Ventricular heterogeneity | 1:40785289:C:T | rs116015634 | 37105979 | ECG cardiac MRI latent space | 2E-15 |
| Ventricular heterogeneity | 1:40785289:C:T | rs116015634 | 34274964 | QT interval | 4E-13 |
| Ventricular heterogeneity | 1:40785289:C:T | rs116015634 | 35389749 | QTc interval | 7E-22 |
| Ventricular heterogeneity | 1:54276945:A:G | rs562408 | 32386560 | TPE interval (resting) | 5E-12 |
| Ventricular heterogeneity | 1:54276945:A:G | rs562408 | 31607149 | T wave morphology restitution during recovery from exercise | 4E-8 |
| Ventricular heterogeneity | 1:54276945:A:G | rs562408 | 28794112 | P wave duration | 2E-8 |
| Ventricular heterogeneity | 1:54276945:A:G | rs562408 | 31607149 | T wave morphology restitution during recovery from exercise (MTAG) | 2E-8 |
| Ventricular heterogeneity | 1:54276945:A:G | rs562408 | 28794112 | P wave duration | 3E-9 |
| Ventricular heterogeneity | 1:61429917:A:C | rs6587925 | 36050321 | QT interval | 2E-13 |
| Ventricular heterogeneity | 1:61429917:A:C | rs6587925 | 36050321 | QT interval | 2E-13 |
| Ventricular heterogeneity | 1:6212077:A:G | rs709208 | 35389749 | QTc interval | 3E-56 |
| Ventricular heterogeneity | 1:6212077:A:G | rs709208 | 27798624 | Resting heart rate | 2E-11 |

| | | | | | |
|---|---|---|---|---|---|
| Ventricular heterogeneity | 1:6212077:A:G | rs709208 | 31607149 | T wave morphology restitution during exercise (MTAG) | 9E-11 |
| Ventricular heterogeneity | 1:6212077:A:G | rs709208 | 31607149 | T wave morphology restitution during exercise | 2E-11 |
| Ventricular heterogeneity | 11:2463573:C:T | rs2074238 | 32916098 | Electrocardiogram morphology (amplitude at temporal datapoints) | 1E-124 |
| Ventricular heterogeneity | 11:2463573:C:T | rs2074238 | 38180560 | 12-lead ECG morphology phenotype | 9E-12 |
| Ventricular heterogeneity | 11:2463573:C:T | rs2074238 | 34274964 | QT interval | 8E-63 |
| Ventricular heterogeneity | 11:2463573:C:T | rs2074238 | 32527199 | QT dynamics during exercise | 3E-9 |
| Ventricular heterogeneity | 11:2463573:C:T | rs2074238 | 31217584 | QT interval | 2E-12 |
| Ventricular heterogeneity | 11:2463573:C:T | rs2074238 | 37105979 | ECG cardiac MRI latent space | 2E-63 |
| Ventricular heterogeneity | 11:2463573:C:T | rs2074238 | 36050321 | QT interval | 4E-400 |
| Ventricular heterogeneity | 11:2463573:C:T | rs2074238 | 29874175 | QT interval | 8E-130 |
| Ventricular heterogeneity | 11:2463573:C:T | rs2074238 | 31607149 | T wave morphology restitution during exercise (MTAG) | 7E-34 |
| Ventricular heterogeneity | 11:2463573:C:T | rs2074238 | 24952745 | QT interval | 2E-28 |
| Ventricular heterogeneity | 11:2463573:C:T | rs2074238 | 31607149 | T wave morphology restitution during recovery from exercise (MTAG) | 5E-58 |
| Ventricular heterogeneity | 11:2463573:C:T | rs2074238 | 31607149 | T wave morphology restitution during recovery from exercise | 1E-59 |
| Ventricular heterogeneity | 11:2463573:C:T | rs2074238 | 38507016 | T amplitude of combined wave in lead V3 | 3E-10 |
| Ventricular heterogeneity | 11:2463573:C:T | rs2074238 | 19305408 | QT interval | 3E-17 |
| Ventricular heterogeneity | 11:2463573:C:T | rs2074238 | 38507016 | T amplitude of combined wave in lead V2 | 3E-10 |
| Ventricular heterogeneity | 11:2463573:C:T | rs2074238 | 38507016 | T amplitude of combined wave in lead V1 | 3E-10 |
| Ventricular heterogeneity | 11:2463573:C:T | rs2074238 | 36050321 | JT interval | 6E-400 |
| Ventricular heterogeneity | 11:2463573:C:T | rs2074238 | 30679814 | QT interval | 7E-28 |
| Ventricular heterogeneity | 11:2463573:C:T | rs2074238 | 32527199 | QT dynamics during exercise | 6E-13 |
| Ventricular heterogeneity | 11:2463573:C:T | rs2074238 | 35389749 | QTc interval | 1E-117 |
| Ventricular heterogeneity | 11:2463573:C:T | rs2074238 | 37105979 | ECG latent space | 2E-75 |
| Ventricular heterogeneity | 11:2463573:C:T | rs2074238 | 38507016 | T amplitude of combined wave in lead V4 | 3E-10 |
| Ventricular heterogeneity | 11:65592439:C:T | rs4787 | 35213538 | Cholesterol to total lipids ratio in large LDL | 2E-8 |
| Ventricular heterogeneity | 11:65592439:C:T | rs4787 | 29212778 | Coronary artery disease | 3E-10 |
| Ventricular heterogeneity | 12:24446644:A:G | rs10842350 | 31607149 | T wave morphology restitution during exercise (MTAG) | 4E-19 |
| Ventricular heterogeneity | 13:73944073:A:G | rs9573330 | 37105979 | ECG cardiac MRI latent space | 5E-15 |
| Ventricular heterogeneity | 13:73944073:A:G | rs9573330 | 27577874 | QRS duration | 5E-8 |
| Ventricular heterogeneity | 13:73944073:A:G | rs9573330 | 40050429 | Atrial fibrillation | 1E-9 |
| Ventricular heterogeneity | 13:73944073:A:G | rs9573330 | 27577874 | QRS duration | 4E-10 |
| Ventricular heterogeneity | 13:73944073:A:G | rs9573330 | 36050321 | QRS duration | 1E-49 |
| Ventricular heterogeneity | 13:73944073:A:G | rs9573330 | 40645996 | Atrial fibrillation | 2E-25 |
| Ventricular heterogeneity | 13:73944073:A:G | rs9573330 | 27577874 | QRS duration | 4E-10 |
| Ventricular heterogeneity | 13:73944073:A:G | rs9573330 | 27577874 | QRS duration | 5E-8 |
| Ventricular heterogeneity | 13:73944073:A:G | rs9573330 | 40645996 | Atrial fibrillation | 2E-25 |
| Ventricular heterogeneity | 13:73944073:A:G | rs9573330 | 37105979 | ECG cardiac MRI latent space | 5E-15 |
| Ventricular heterogeneity | 13:73944073:A:G | rs9573330 | 40050429 | Atrial fibrillation | 1E-9 |
| Ventricular heterogeneity | 13:73944073:A:G | rs9573330 | 36050321 | QRS duration | 1E-49 |
| Ventricular heterogeneity | 14:23439686:C:G | rs117526881 | 36918541 | Spatial QRS-T angle | 3E-12 |
| Ventricular heterogeneity | 14:23439686:C:G | rs117526881 | 39789286 | Pulse rate (UKB data field 102) | 3E-41 |
| Ventricular heterogeneity | 16:11597897:C:T | rs8049607 | 32527199 | QT dynamics during exercise | 4E-7 |
| Ventricular heterogeneity | 16:11597897:C:T | rs8049607 | 23166209 | QT interval | 7E-7 |
| Ventricular heterogeneity | 16:11597897:C:T | rs8049607 | 32527199 | QT dynamics during exercise | 8E-14 |
| Ventricular heterogeneity | 16:11597897:C:T | rs8049607 | 31217584 | QT interval | 2E-10 |
| Ventricular heterogeneity | 16:11597897:C:T | rs8049607 | 29874175 | QT interval | 8E-44 |
| Ventricular heterogeneity | 16:11597897:C:T | rs8049607 | 19305408 | QT interval | 5E-15 |
| Ventricular heterogeneity | 16:11597897:C:T | rs8049607 | 19305409 | QT interval | 6E-15 |
| Ventricular heterogeneity | 16:11597897:C:T | rs8049607 | 19305409 | QT interval | 6E-15 |
| Ventricular heterogeneity | 16:11597897:C:T | rs8049607 | 19305408 | QT interval | 5E-15 |
| Ventricular heterogeneity | 16:11597897:C:T | rs8049607 | 23166209 | QT interval | 7E-7 |
| Ventricular heterogeneity | 16:11597897:C:T | rs8049607 | 32527199 | QT dynamics during exercise | 8E-14 |
| Ventricular heterogeneity | 16:11597897:C:T | rs8049607 | 32527199 | QT dynamics during exercise | 5E-8 |
| Ventricular heterogeneity | 16:11597897:C:T | rs8049607 | 29874175 | QT interval | 8E-44 |
| Ventricular heterogeneity | 16:11597897:C:T | rs8049607 | 31217584 | QT interval | 2E-10 |
| Ventricular heterogeneity | 16:959667:A:G | rs11248957 | 39572784 | Dilated cardiomyopathy | 5E-6 |
| Ventricular heterogeneity | 2:178857204:A:T | rs76580576 | 39543113 | End-diastolic bi-ventricular shape (principal component 1) | 2E-15 |
| Ventricular heterogeneity | 3:38645878:C:T | rs7373492 | 36050321 | QT interval | 2E-80 |
| Ventricular heterogeneity | 8:105335669:A:T | rs72671655 | 38180560 | 12-lead ECG morphology phenotype | 6E-11 |
| Ventricular heterogeneity | 8:105335669:A:T | rs72671655 | 32916098 | Electrocardiogram morphology (amplitude at temporal datapoints) | 6E-12 |
| Ventricular heterogeneity | 8:105335669:A:T | rs72671655 | 36271874 | QT interval | 5E-8 |
| Ventricular heterogeneity | 8:105335669:A:T | rs72671655 | 39789286 | NTPROBNP protein levels | 3E-22 |
| Ventricular heterogeneity | 8:105335669:A:T | rs72671655 | 36050321 | QT interval | 1E-18 |
| Ventricular heterogeneity | 8:105335669:A:T | rs72671655 | 35210625 | Brugada syndrome | 3E-13 |
| Ventricular heterogeneity | 8:105335669:A:T | rs72671655 | 32439900 | PR interval | 7E-22 |
| Ventricular heterogeneity | 8:105335669:A:T | rs72671655 | 36050321 | JT interval | 2E-25 |
| Ventricular heterogeneity | 8:105335669:A:T | rs72671655 | 37105979 | ECG latent space | 7E-10 |
| Ventricular heterogeneity | 8:105335669:A:T | rs72671655 | 34274964 | QT interval | 1E-8 |
| Ventricular heterogeneity | 8:105335669:A:T | rs72671655 | 34274964 | QT interval | 1E-8 |
| Ventricular heterogeneity | 8:105335669:A:T | rs72671655 | 32916098 | Electrocardiogram morphology (amplitude at temporal datapoints) | 3E-12 |
| Ventricular heterogeneity | 8:105335669:A:T | rs72671655 | 32439900 | PR interval | 7E-22 |
| Ventricular heterogeneity | 8:105335669:A:T | rs72671655 | 37105979 | ECG latent space | 7E-10 |
| Ventricular heterogeneity | 8:105335669:A:T | rs72671655 | 36271874 | QT interval | 5E-8 |
| Ventricular heterogeneity | 8:105335669:A:T | rs72671655 | 35210625 | Brugada syndrome | 3E-13 |
| Ventricular heterogeneity | 8:105335669:A:T | rs72671655 | 36050321 | QT interval | 1E-18 |
| Ventricular heterogeneity | 8:105335669:A:T | rs72671655 | 36050321 | JT interval | 2E-25 |
| Ventricular heterogeneity | 8:105335669:A:T | rs72671655 | 38180560 | 12-lead ECG morphology phenotype | 6E-11 |
| Ventricular heterogeneity | 8:105335669:A:T | rs72671655 | 39789286 | NTPROBNP protein levels | 3E-22 |
| Prominent T-wave | 1:111920327:T:TCC | rs776293589 | 38507016 | R peak area in lead V5 | 3E-10 |
| Prominent T-wave | 1:112017615:A:G | rs116532272 | 38507016 | R peak area in lead V4 | 3E-10 |
| Prominent T-wave | 1:112017615:A:G | rs116532272 | 37500982 | Bone mineral density mean | 1E-300 |
| Prominent T-wave | 1:112017615:A:G | rs116532272 | 32439900 | PR interval | 7E-49 |
| Prominent T-wave | 1:112017615:A:G | rs116532272 | 32386560 | TPE interval (resting) | 9E-10 |
| Prominent T-wave | 1:156436589:C:G | rs11264483 | 30595370 | Body mass index | 4E-12 |
| Prominent T-wave | 1:156436589:C:G | rs11264483 | 36581621 | Body mass index | 2E-17 |
| Prominent T-wave | 1:156436589:C:G | rs11264483 | 30595370 | Body mass index | 4E-12 |
| Prominent T-wave | 1:156436589:C:G | rs11264483 | 36581621 | Body mass index | 2E-17 |
| Prominent T-wave | 1:156436589:C:G | rs11264483 | 35870639 | Eotaxin level in Chronic kidney disease with hypertension and no diabetes (5301_7) | 2E-15 |
| Prominent T-wave | 1:228763381:A:G | rs4654652 | 36224396 | Height | 1E-9 |
| Prominent T-wave | 1:228763381:A:G | rs4654652 | 32009195 | Accrued duration of remission in mepolizumab-treated eosinophilic granulomatosis with polyangiitis | 4E-7 |
| Prominent T-wave | 1:228763381:A:G | rs4654652 | 28165464 | Chronic lymphocytic leukemia | 1E-10 |
| Prominent T-wave | 1:54270301:C:T | rs1537430 | 37105979 | ECG cardiac MRI latent space | 3E-12 |
| Prominent T-wave | 1:61429585:A:C | rs6587924 | 36918541 | Spatial QRS-T angle | 1E-73 |
| Prominent T-wave | 1:61429585:A:C | rs6587924 | 32814899 | Myocardial fractal dimension (slice 4) | 5E-15 |
| Prominent T-wave | 1:61429585:A:C | rs6587924 | 32814899 | Myocardial fractal dimension (slice 3) | 5E-6 |
| Prominent T-wave | 1:61429585:A:C | rs6587924 | 30679814 | QRS duration | 2E-21 |
| Prominent T-wave | 1:61429585:A:C | rs6587924 | 32814899 | Myocardial fractal dimension (slice 7) | 1E-10 |
| Prominent T-wave | 1:61429585:A:C | rs6587924 | 32814899 | Myocardial fractal dimension (slice 6) | 2E-16 |
| Prominent T-wave | 1:61429585:A:C | rs6587924 | 32439900 | PR interval | 3E-8 |
| Prominent T-wave | 1:61429585:A:C | rs6587924 | 32439900 | PR interval | 7E-7 |
| Prominent T-wave | 1:61429585:A:C | rs6587924 | 32814899 | Myocardial fractal dimension (slice 5) | 2E-14 |
| Prominent T-wave | 1:61429585:A:C | rs6587924 | 30679814 | QRS duration | 2E-21 |
| Prominent T-wave | 1:61429585:A:C | rs6587924 | 32814899 | Myocardial fractal dimension (slice 4) | 5E-15 |
| Prominent T-wave | 1:61429585:A:C | rs6587924 | 32814899 | Myocardial fractal dimension (slice 7) | 1E-10 |
| Prominent T-wave | 1:61429585:A:C | rs6587924 | 32814899 | Myocardial fractal dimension (slice 3) | 5E-6 |
| Prominent T-wave | 1:61429585:A:C | rs6587924 | 32814899 | Myocardial fractal dimension (slice 6) | 2E-16 |
| Prominent T-wave | 1:61429585:A:C | rs6587924 | 32814899 | Myocardial fractal dimension (slice 5) | 2E-14 |
| Prominent T-wave | 1:61429585:A:C | rs6587924 | 32439900 | PR interval | 7E-7 |
| Prominent T-wave | 1:61429585:A:C | rs6587924 | 32439900 | PR interval | 3E-8 |
| Prominent T-wave | 1:61429585:A:C | rs6587924 | 36918541 | Spatial QRS-T angle | 1E-73 |
| Prominent T-wave | 1:6219310:C:G | rs846111 | 32916098 | Electrocardiogram morphology (amplitude at temporal datapoints) | 2E-20 |
| Prominent T-wave | 1:6219310:C:G | rs846111 | 37105979 | ECG latent space | 2E-38 |
| Prominent T-wave | 1:6219310:C:G | rs846111 | 24952745 | QT interval | 7E-40 |
| Prominent T-wave | 1:6219310:C:G | rs846111 | 39024449 | Cardiac pacemaker in situ (PheCode 426.91) | 2E-13 |
| Prominent T-wave | 1:6219310:C:G | rs846111 | 34274964 | QT interval | 8E-18 |
| Prominent T-wave | 1:6219310:C:G | rs846111 | 37105979 | ECG cardiac MRI latent space | 2E-36 |
| Prominent T-wave | 1:6219310:C:G | rs846111 | 36050321 | JT interval | 2E-202 |

| | | | | | |
|---|---|---|---|---|---|
| Prominent T-wave | 1:6219310:C:G | rs846111 | 32602732 | Electrocardiographic traits (multivariate) | 1E-11 |
| Prominent T-wave | 1:6219310:C:G | rs846111 | 40645996 | Atrial fibrillation | 8E-15 |
| Prominent T-wave | 1:6219310:C:G | rs846111 | 39024449 | Cardiac pacemaker in situ (PheCode 426.91) | 2E-12 |
| Prominent T-wave | 1:6219310:C:G | rs846111 | 36050321 | QT interval | 3E-186 |
| Prominent T-wave | 1:6219310:C:G | rs846111 | 19305409 | QT interval | 4E-16 |
| Prominent T-wave | 1:6219310:C:G | rs846111 | 31217584 | QT interval | 2E-11 |
| Prominent T-wave | 1:6219310:C:G | rs846111 | 39966646 | Hypertrophic cardiomyopathy (sarcomere-negative) | 1E-10 |
| Prominent T-wave | 1:6219310:C:G | rs846111 | 33495597 | Hypertrophic cardiomyopathy (sarcomere negative) | 6E-7 |
| Prominent T-wave | 1:6219310:C:G | rs846111 | 36376295 | Heart failure (multivariate analysis) | 6E-9 |
| Prominent T-wave | 1:6219310:C:G | rs846111 | 19305408 | QT interval | 1E-16 |
| Prominent T-wave | 1:6219310:C:G | rs846111 | 40645996 | Atrial fibrillation | 8E-14 |
| Prominent T-wave | 1:6219310:C:G | rs846111 | 19305409 | QT interval | 4E-16 |
| Prominent T-wave | 1:6219310:C:G | rs846111 | 19305408 | QT interval | 1E-16 |
| Prominent T-wave | 1:6219310:C:G | rs846111 | 24952745 | QT interval | 7E-40 |
| Prominent T-wave | 1:6219310:C:G | rs846111 | 34274964 | QT interval | 7E-25 |
| Prominent T-wave | 1:6219310:C:G | rs846111 | 40645996 | Atrial fibrillation | 8E-14 |
| Prominent T-wave | 1:6219310:C:G | rs846111 | 40645996 | Atrial fibrillation | 8E-15 |
| Prominent T-wave | 1:6219310:C:G | rs846111 | 32916098 | Electrocardiogram morphology (amplitude at temporal datapoints) | 6E-13 |
| Prominent T-wave | 1:6219310:C:G | rs846111 | 33495597 | Hypertrophic cardiomyopathy (sarcomere negative) | 6E-7 |
| Prominent T-wave | 1:6219310:C:G | rs846111 | 39024449 | Cardiac pacemaker in situ (PheCode 426.91) | 2E-13 |
| Prominent T-wave | 1:6219310:C:G | rs846111 | 32602732 | Electrocardiographic traits (multivariate) | 1E-11 |
| Prominent T-wave | 1:6219310:C:G | rs846111 | 31217584 | QT interval | 2E-11 |
| Prominent T-wave | 1:6219310:C:G | rs846111 | 37105979 | ECG cardiac MRI latent space | 2E-36 |
| Prominent T-wave | 1:6219310:C:G | rs846111 | 37105979 | ECG latent space | 2E-38 |
| Prominent T-wave | 1:6219310:C:G | rs846111 | 36376295 | Heart failure (multivariate analysis) | 6E-9 |
| Prominent T-wave | 1:6219310:C:G | rs846111 | 36050321 | JT interval | 2E-202 |
| Prominent T-wave | 1:6219310:C:G | rs846111 | 36050321 | QT interval | 3E-186 |
| Prominent T-wave | 1:6219310:C:G | rs846111 | 39024449 | Cardiac pacemaker in situ (PheCode 426.91) | 2E-12 |
| Prominent T-wave | 1:6219310:C:G | rs846111 | 39966646 | Hypertrophic cardiomyopathy (sarcomere-negative) | 1E-10 |
| Prominent T-wave | 1:9441433:A:G | rs9662546 | 36224396 | Height | 7E-27 |
| Prominent T-wave | 1:9441433:A:G | rs9662546 | 36224396 | Height | 9E-8 |
| Prominent T-wave | 10:33348012:A:G | rs2804886 | 38507016 | R start and S end in voltage difference in lead II | 3E-10 |
| Prominent T-wave | 10:33365363:A:G | rs10827249 | 37105979 | ECG latent space | 1E-17 |
| Prominent T-wave | 10:52452837:C:T | rs1194743 | 37105979 | ECG latent space | 8E-17 |
| Prominent T-wave | 10:52452837:C:T | rs1194743 | 38507016 | S amplitude of combined wave in lead V5 | 3E-10 |
| Prominent T-wave | 10:52452837:C:T | rs1194743 | 32602732 | Electrocardiographic traits (multivariate) | 2E-9 |
| Prominent T-wave | 10:52452837:C:T | rs1194743 | 36918541 | Spatial QRS-T angle | 4E-8 |
| Prominent T-wave | 10:52452837:C:T | rs1194743 | 38507016 | R and S amplitude difference in lead aVR | 3E-10 |
| Prominent T-wave | 10:52452837:C:T | rs1194743 | 38180560 | 12-lead ECG morphology phenotype | 3E-11 |
| Prominent T-wave | 10:52452837:C:T | rs1194743 | 36918541 | Spatial QRS-T angle | 1E-8 |
| Prominent T-wave | 10:52452837:C:T | rs1194743 | 38507016 | R peak area in lead V5 | 3E-10 |
| Prominent T-wave | 10:52452837:C:T | rs1194743 | 38507016 | R start and S end in voltage difference in lead V6 | 3E-10 |
| Prominent T-wave | 10:52452837:C:T | rs1194743 | 37105979 | ECG cardiac MRI latent space | 5E-18 |
| Prominent T-wave | 10:52452837:C:T | rs1194743 | 32602732 | Electrocardiographic traits (multivariate) | 2E-9 |
| Prominent T-wave | 10:52452837:C:T | rs1194743 | 37105979 | ECG cardiac MRI latent space | 5E-18 |
| Prominent T-wave | 10:52452837:C:T | rs1194743 | 37105979 | ECG latent space | 8E-17 |
| Prominent T-wave | 10:52452837:C:T | rs1194743 | 36918541 | Spatial QRS-T angle | 1E-8 |
| Prominent T-wave | 10:52452837:C:T | rs1194743 | 36918541 | Spatial QRS-T angle | 4E-8 |
| Prominent T-wave | 10:52452837:C:T | rs1194743 | 38507016 | R peak area in lead V5 | 3E-10 |
| Prominent T-wave | 10:52452837:C:T | rs1194743 | 38507016 | S amplitude of combined wave in lead V5 | 3E-10 |
| Prominent T-wave | 10:52452837:C:T | rs1194743 | 38507016 | R start and S end in voltage difference in lead V6 | 3E-10 |
| Prominent T-wave | 10:52452837:C:T | rs1194743 | 38507016 | R and S amplitude difference in lead aVR | 3E-10 |
| Prominent T-wave | 10:52452837:C:T | rs1194743 | 38180560 | 12-lead ECG morphology phenotype | 3E-11 |
| Prominent T-wave | 10:63629449:C:G | rs36000532 | 35762941 | Systolic blood pressure | 1E-9 |
| Prominent T-wave | 11:47324827:A:G | rs61897361 | 37105979 | ECG latent space | 8E-13 |
| Prominent T-wave | 11:47353377:C:G | rs11039194 | 30578418 | Systolic blood pressure | 2E-17 |
| Prominent T-wave | 12:114928864:A:T | rs10850405 | 38507016 | S amplitude of combined wave in lead V6 | 3E-10 |
| Prominent T-wave | 12:65558128:C:T | rs4285921 | 36050321 | QRS duration | 9E-16 |
| Prominent T-wave | 13:50199654:C:T | rs2812228 | 32916098 | Electrocardiogram morphology (amplitude at temporal datapoints) | 1E-19 |
| Prominent T-wave | 15:57962547:C:T | rs2119859 | 34560273 | Cortical surface area | 1E-17 |
| Prominent T-wave | 15:57962547:C:T | rs2119859 | 34560273 | Cortical surface area | 1E-17 |
| Prominent T-wave | 15:57962547:C:T | rs2119859 | 36918541 | Spatial QRS-T angle | 2E-12 |
| Prominent T-wave | 16:11587842:A:G | rs12923640 | 38180560 | 12-lead ECG morphology phenotype | 4E-11 |
| Prominent T-wave | 16:58424541:C:T | rs6499956 | 36918541 | Spatial QRS-T angle | 2E-8 |
| Prominent T-wave | 16:58424541:C:T | rs6499956 | 36918541 | Spatial QRS-T angle | 2E-8 |
| Prominent T-wave | 17:12643031:C:T | rs9909644 | 33462482 | OTU97_74 (Alistipes) abundance | 2E-6 |
| Prominent T-wave | 17:12643031:C:T | rs9909644 | 37264206 | Prostate-specific antigen levels | 9E-10 |
| Prominent T-wave | 17:12643031:C:T | rs9909644 | 39930085 | Prostate-specific antigen levels | 2E-32 |
| Prominent T-wave | 17:12643031:C:T | rs9909644 | 30595370 | Lung function (FEV1/FVC) | 4E-13 |
| Prominent T-wave | 17:12643031:C:T | rs9909644 | 39789286 | FEV1 FVC ratio Z score (UKB data field 20258) | 4E-12 |
| Prominent T-wave | 17:12643031:C:T | rs9909644 | 40050615 | Uterine fibroids | 2E-10 |
| Prominent T-wave | 17:12643031:C:T | rs9909644 | 34594039 | Uterine fibroids | 7E-11 |
| Prominent T-wave | 17:12643031:C:T | rs9909644 | 40050615 | Uterine fibroids | 1E-13 |
| Prominent T-wave | 17:12643031:C:T | rs9909644 | 36726022 | Uterine leiomyomata | 2E-8 |
| Prominent T-wave | 17:12643031:C:T | rs9909644 | 39024449 | Elevated prostate specific antigen [PSA] (PheCode 796) | 1E-17 |
| Prominent T-wave | 17:12643031:C:T | rs9909644 | 39024449 | prostate-specific antigen (PSA, minimum, inv-norm transformed) | 1E-11 |
| Prominent T-wave | 17:12643031:C:T | rs9909644 | 39024449 | prostate-specific antigen (PSA, maximum, inv-norm transformed) | 1E-17 |
| Prominent T-wave | 17:12643031:C:T | rs9909644 | 39024449 | Enlarged prostate (Benign prostatic hyperplasia) | 2E-11 |
| Prominent T-wave | 17:12643031:C:T | rs9909644 | 39024449 | prostate-specific antigen (PSA, mean, inv-norm transformed) | 3E-16 |
| Prominent T-wave | 17:18160127:C:T | rs712273 | 32888493 | Red blood cell count | 5E-17 |
| Prominent T-wave | 17:18160127:C:T | rs712273 | 32888493 | Red blood cell count | 5E-17 |
| Prominent T-wave | 17:18160127:C:T | rs712273 | 38789058 | Pallidum iron levels (R2* MRI) | 1E-12 |
| Prominent T-wave | 18:35092872:A:G | rs497999 | 38036550 | Left ventricular end systole inferoseptal wall thickness | 1E-10 |
| Prominent T-wave | 18:35092872:A:G | rs497999 | 39966646 | Left ventricular wall thickness (maximal) | 3E-8 |
| Prominent T-wave | 18:35092872:A:G | rs497999 | 38036550 | Left ventricular end diastole anterospetal wall thickness | 2E-13 |
| Prominent T-wave | 18:35092872:A:G | rs497999 | 39966646 | Hypertrophic cardiomyopathy (MTAG) | 1E-8 |
| Prominent T-wave | 18:35092872:A:G | rs497999 | 39966646 | Left ventricular concentricity (left ventricular mass / left ventricular end diastolic volume) | 2E-8 |
| Prominent T-wave | 18:35092872:A:G | rs497999 | 39966646 | Left ventricular wall thickness (mean) | 8E-8 |
| Prominent T-wave | 18:35092872:A:G | rs497999 | 38036550 | Left ventricular end systole inferoseptal wall thickness | 1E-10 |
| Prominent T-wave | 18:35092872:A:G | rs497999 | 38036550 | Left ventricular end diastole anterospetal wall thickness | 2E-13 |
| Prominent T-wave | 18:35092872:A:G | rs497999 | 39966646 | Left ventricular concentricity (left ventricular mass / left ventricular end diastolic volume) | 2E-8 |
| Prominent T-wave | 18:35092872:A:G | rs497999 | 39966646 | Left ventricular wall thickness (maximal) | 3E-8 |
| Prominent T-wave | 18:35092872:A:G | rs497999 | 39966646 | Left ventricular wall thickness (mean) | 8E-8 |
| Prominent T-wave | 18:35092872:A:G | rs497999 | 39966646 | Hypertrophic cardiomyopathy (MTAG) | 1E-8 |
| Prominent T-wave | 18:44869650:A:G | rs582521 | 30679814 | QRS duration | 2E-11 |
| Prominent T-wave | 19:46346189:A:G | rs55665939 | 37156999 | Crohn's disease | 3E-9 |
| Prominent T-wave | 19:46346189:A:G | rs55665939 | 32888493 | Lymphocyte count | 8E-12 |
| Prominent T-wave | 19:46346189:A:G | rs55665939 | 31900758 | C-reactive protein levels | 1E-12 |
| Prominent T-wave | 19:46346189:A:G | rs55665939 | 37156999 | Inflammatory bowel disease | 4E-7 |
| Prominent T-wave | 19:46346189:A:G | rs55665939 | 32888493 | Lymphocyte count | 3E-14 |
| Prominent T-wave | 19:46346189:A:G | rs55665939 | 32888494 | Lymphocyte count | 8E-13 |
| Prominent T-wave | 19:46346189:A:G | rs55665939 | 36050321 | QT interval | 3E-17 |
| Prominent T-wave | 2:212498079:A:AAAC | rs144895783 | 38507016 | R start and S end in voltage difference in lead aVR | 3E-10 |
| Prominent T-wave | 2:36425673:G:T | rs3770900 | 27577874 | QRS duration | 1E-10 |
| Prominent T-wave | 3:38596503:C:T | rs6599220 | 38180560 | 12-lead ECG morphology phenotype | 2E-14 |
| Prominent T-wave | 3:38618461:C:T | rs55824920 | 36918541 | Spatial QRS-T angle | 1E-19 |
| Prominent T-wave | 3:38618461:C:T | rs55824920 | 38507016 | R start and S end in voltage difference in lead I | 3E-10 |
| Prominent T-wave | 3:38618461:C:T | rs55824920 | 38180560 | 12-lead ECG morphology phenotype | 9E-12 |
| Prominent T-wave | 3:38618461:C:T | rs55824920 | 36918541 | Spatial QRS-T angle | 5E-20 |
| Prominent T-wave | 3:38618461:C:T | rs55824920 | 36918541 | Frontal QRS-T angle | 1E-13 |
| Prominent T-wave | 3:38618461:C:T | rs55824920 | 36918541 | Frontal QRS-T angle | 2E-13 |
| Prominent T-wave | 4:110680831:A:G | rs2595116 | 39537608 | Atrial fibrillation (MTAG) | 3E-81 |
| Prominent T-wave | 4:23819105:A:G | rs2970851 | 39024449 | Left bundle branch block (PheCode 426.32) | 9E-13 |
| Prominent T-wave | 5:108884853:C:T | rs75421844 | 40374629 | Forced expiratory volume (baseline) | 4E-13 |
| Prominent T-wave | 5:108884853:C:T | rs75421844 | 38965376 | Body size (confirmatory factor analysis Factor 21) | 2E-21 |
| Prominent T-wave | 5:108884853:C:T | rs75421844 | 37277458 | Multi-trait sex score | 1E-10 |
| Prominent T-wave | 5:108884853:C:T | rs75421844 | 40374629 | Physical function (baseline) | 1E-25 |

| | | | | | |
|---|---|---|---|---|---|
| Prominent T-wave | 5:108884853:C:T | rs75421844 | 38965376 | Body size (confirmatory factor analysis Factor 21) | 2E-21 |
| Prominent T-wave | 5:108884853:C:T | rs75421844 | 40374629 | Physical function (baseline) | 1E-25 |
| Prominent T-wave | 5:108884853:C:T | rs75421844 | 37277458 | Multi-trait sex score | 1E-10 |
| Prominent T-wave | 5:108884853:C:T | rs75421844 | 40374629 | Forced expiratory volume (baseline) | 4E-13 |
| Prominent T-wave | 5:108884853:C:T | rs75421844 | 36474045 | Coronary artery disease | 1E-9 |
| Prominent T-wave | 5:173217014:C:T | rs12652726 | 32916098 | Electrocardiogram morphology (amplitude at temporal datapoints) | 1E-16 |
| Prominent T-wave | 5:173217014:C:T | rs12652726 | 39024449 | heart rate (HR, minimum, inv-normal transformed) | 3E-24 |
| Prominent T-wave | 5:173217014:C:T | rs12652726 | 37105979 | Cardiac MRI latent space | 1E-8 |
| Prominent T-wave | 5:173217014:C:T | rs12652726 | 32916098 | Electrocardiogram morphology (amplitude at temporal datapoints) | 7E-10 |
| Prominent T-wave | 6:118333857:C:T | rs72967533 | 36918541 | Frontal QRS-T angle | 2E-8 |
| Prominent T-wave | 6:118333857:C:T | rs72967533 | 36918541 | Frontal QRS-T angle | 2E-8 |
| Prominent T-wave | 6:36679512:A:G | rs3176326 | 39966646 | Hypertrophic cardiomyopathy | 3E-24 |
| Prominent T-wave | 6:36679512:A:G | rs3176326 | 32602732 | Electrocardiographic traits (multivariate) | 1E-11 |
| Prominent T-wave | 6:36679512:A:G | rs3176326 | 37105979 | Cardiac MRI latent space | 1E-15 |
| Prominent T-wave | 6:36679512:A:G | rs3176326 | 39024449 | Atrial flutter (PheCode 427.22) | 1E-15 |
| Prominent T-wave | 6:36679512:A:G | rs3176326 | 39024449 | Congestive heart failure (CHF) NOS (PheCode 428.1) | 3E-25 |
| Prominent T-wave | 6:36679512:A:G | rs3176326 | 39572784 | Dilated cardiomyopathy (MTAG) | 3E-19 |
| Prominent T-wave | 6:36679512:A:G | rs3176326 | 39024449 | pro-brain natriuretic peptide (proBNP, mean, inv-norm transformed) | 7E-12 |
| Prominent T-wave | 6:36679512:A:G | rs3176326 | 36050321 | QT interval | 9E-9 |
| Prominent T-wave | 6:36679512:A:G | rs3176326 | 39024449 | Congestive heart failure (CHF) NOS (PheCode 428.1) | 1E-25 |
| Prominent T-wave | 6:36679512:A:G | rs3176326 | 39024449 | Premature beats (PheCode 427.6) | 2E-18 |
| Prominent T-wave | 6:36679512:A:G | rs3176326 | 39024449 | Atrial fibrillation and flutter (PheCode 427.2) | 3E-33 |
| Prominent T-wave | 6:36679512:A:G | rs3176326 | 36050321 | QRS duration | 3E-173 |
| Prominent T-wave | 6:36679512:A:G | rs3176326 | 39024449 | Atrial fibrillation and flutter (PheCode 427.2) | 2E-22 |
| Prominent T-wave | 6:36679512:A:G | rs3176326 | 39024449 | Primary/intrinsic cardiomyopathies (PheCode 425.1) | 3E-28 |
| Prominent T-wave | 6:36679512:A:G | rs3176326 | 39024449 | pro-brain natriuretic peptide (proBNP, minimum, inv-norm transformed) | 3E-15 |
| Prominent T-wave | 6:36679512:A:G | rs3176326 | 39024449 | Heart failure with reduced EF [Systolic or combined heart failure] (PheCode 428.3) | 7E-34 |
| Prominent T-wave | 6:36679512:A:G | rs3176326 | 32439900 | PR interval | 1E-12 |
| Prominent T-wave | 6:36679512:A:G | rs3176326 | 30679814 | QRS duration | 4E-25 |
| Prominent T-wave | 6:36679512:A:G | rs3176326 | 36050321 | JT interval | 4E-81 |
| Prominent T-wave | 6:36679512:A:G | rs3176326 | 33495597 | Hypertrophic cardiomyopathy | 2E-11 |
| Prominent T-wave | 6:36679512:A:G | rs3176326 | 39024449 | Cardiomyopathy (PheCode 425) | 2E-23 |
| Prominent T-wave | 6:36679512:A:G | rs3176326 | 39024449 | Congestive heart failure; nonhypertensive (PheCode 428) | 7E-29 |
| Prominent T-wave | 6:36679512:A:G | rs3176326 | 39024449 | Congestive heart failure; nonhypertensive (PheCode 428) | 2E-33 |
| Prominent T-wave | 6:36679512:A:G | rs3176326 | 29892015 | Atrial fibrillation | 8E-11 |
| Prominent T-wave | 6:36679512:A:G | rs3176326 | 39024449 | Cardiac defibrillator in situ (PheCode 426.92) | 1E-18 |
| Prominent T-wave | 6:36679512:A:G | rs3176326 | 39966646 | Hypertrophic cardiomyopathy (sarcomere-negative) | 3E-20 |
| Prominent T-wave | 6:36679512:A:G | rs3176326 | 39543113 | End-diastolic bi-ventricular shape (principal component 3) | 1E-8 |
| Prominent T-wave | 6:36679512:A:G | rs3176326 | 37429843 | Heart failure | 3E-22 |
| Prominent T-wave | 6:36679512:A:G | rs3176326 | 39537608 | Atrial fibrillation (MTAG) | 5E-13 |
| Prominent T-wave | 6:36679512:A:G | rs3176326 | 39966646 | Hypertrophic cardiomyopathy (MTAG) | 9E-45 |
| Prominent T-wave | 6:36679512:A:G | rs3176326 | 36918541 | Frontal QRS-T angle | 3E-18 |
| Prominent T-wave | 6:36679512:A:G | rs3176326 | 39024449 | Cardiomyopathy (PheCode 425) | 3E-27 |
| Prominent T-wave | 6:36679512:A:G | rs3176326 | 35872910 | Atrial fibrillation (MTAG) | 5E-14 |
| Prominent T-wave | 6:36679512:A:G | rs3176326 | 36653681 | Atrial fibrillation | 7E-20 |
| Prominent T-wave | 6:36679512:A:G | rs3176326 | 33495597 | Hypertrophic cardiomyopathy (sarcomere negative) | 1E-8 |
| Prominent T-wave | 6:36679512:A:G | rs3176326 | 39024449 | Atrial fibrillation (PheCode 427.21) | 1E-22 |
| Prominent T-wave | 6:36679512:A:G | rs3176326 | 39024449 | Atrial fibrillation (PheCode 427.21) | 2E-31 |
| Prominent T-wave | 6:36679512:A:G | rs3176326 | 39024449 | Heart failure with reduced EF [Systolic or combined heart failure] (PheCode 428.3) | 7E-34 |
| Prominent T-wave | 6:36679512:A:G | rs3176326 | 40645996 | Atrial fibrillation | 1E-68 |
| Prominent T-wave | 6:36679512:A:G | rs3176326 | 37105979 | ECG latent space | 3E-54 |
| Prominent T-wave | 6:36679512:A:G | rs3176326 | 35872910 | Cardioembolic stroke (MTAG) | 5E-13 |
| Prominent T-wave | 6:36679512:A:G | rs3176326 | 40195560 | Heart failure | 4E-57 |
| Prominent T-wave | 6:36679512:A:G | rs3176326 | 39024449 | Premature beats (PheCode 427.6) | 3E-20 |
| Prominent T-wave | 6:36679512:A:G | rs3176326 | 39024449 | Primary/intrinsic cardiomyopathies (PheCode 425.1) | 2E-24 |
| Prominent T-wave | 6:36679512:A:G | rs3176326 | 30061737 | Atrial fibrillation | 1E-13 |
| Prominent T-wave | 6:36679512:A:G | rs3176326 | 39024449 | pro-brain natriuretic peptide (proBNP, minimum, inv-norm transformed) | 1E-14 |
| Prominent T-wave | 6:36679512:A:G | rs3176326 | 37105979 | ECG cardiac MRI latent space | 3E-65 |
| Prominent T-wave | 6:36679512:A:G | rs3176326 | 40050429 | Atrial fibrillation | 1E-34 |
| Prominent T-wave | 6:36679512:A:G | rs3176326 | 31251759 | QRS duration | 2E-19 |
| Prominent T-wave | 6:36679512:A:G | rs3176326 | 39537608 | Atrial fibrillation (MTAG) | 5E-13 |
| Prominent T-wave | 6:36679512:A:G | rs3176326 | 40645996 | Atrial fibrillation | 1E-68 |
| Prominent T-wave | 6:36679512:A:G | rs3176326 | 29892015 | Atrial fibrillation | 8E-11 |
| Prominent T-wave | 6:36679512:A:G | rs3176326 | 30679814 | QRS duration | 4E-25 |
| Prominent T-wave | 6:36679512:A:G | rs3176326 | 30061737 | Atrial fibrillation | 1E-13 |
| Prominent T-wave | 6:36679512:A:G | rs3176326 | 33495597 | Hypertrophic cardiomyopathy | 2E-11 |
| Prominent T-wave | 6:36679512:A:G | rs3176326 | 33495597 | Hypertrophic cardiomyopathy (sarcomere negative) | 1E-8 |
| Prominent T-wave | 6:36679512:A:G | rs3176326 | 31251759 | QRS duration | 2E-19 |
| Prominent T-wave | 6:36679512:A:G | rs3176326 | 39024449 | pro-brain natriuretic peptide (proBNP, minimum, inv-norm transformed) | 1E-14 |
| Prominent T-wave | 6:36679512:A:G | rs3176326 | 37429843 | Heart failure | 3E-22 |
| Prominent T-wave | 6:36679512:A:G | rs3176326 | 39024449 | Atrial fibrillation and flutter (PheCode 427.2) | 3E-33 |
| Prominent T-wave | 6:36679512:A:G | rs3176326 | 39024449 | Atrial flutter (PheCode 427.22) | 1E-15 |
| Prominent T-wave | 6:36679512:A:G | rs3176326 | 39024449 | Cardiomyopathy (PheCode 425) | 2E-23 |
| Prominent T-wave | 6:36679512:A:G | rs3176326 | 39024449 | Primary/intrinsic cardiomyopathies (PheCode 425.1) | 2E-24 |
| Prominent T-wave | 6:36679512:A:G | rs3176326 | 39024449 | Congestive heart failure; nonhypertensive (PheCode 428) | 2E-33 |
| Prominent T-wave | 6:36679512:A:G | rs3176326 | 39024449 | Congestive heart failure (CHF) NOS (PheCode 428.1) | 1E-25 |
| Prominent T-wave | 6:36679512:A:G | rs3176326 | 39024449 | Heart failure with reduced EF [Systolic or combined heart failure] (PheCode 428.3) | 7E-34 |
| Prominent T-wave | 6:36679512:A:G | rs3176326 | 39024449 | Atrial fibrillation (PheCode 427.21) | 2E-31 |
| Prominent T-wave | 6:36679512:A:G | rs3176326 | 39024449 | Premature beats (PheCode 427.6) | 2E-18 |
| Prominent T-wave | 6:36679512:A:G | rs3176326 | 32439900 | PR interval | 1E-12 |
| Prominent T-wave | 6:36679512:A:G | rs3176326 | 32602732 | Electrocardiographic traits (multivariate) | 1E-11 |
| Prominent T-wave | 6:36679512:A:G | rs3176326 | 37105979 | ECG cardiac MRI latent space | 3E-65 |
| Prominent T-wave | 6:36679512:A:G | rs3176326 | 37105979 | Cardiac MRI latent space | 1E-15 |
| Prominent T-wave | 6:36679512:A:G | rs3176326 | 37105979 | ECG latent space | 3E-54 |
| Prominent T-wave | 6:36679512:A:G | rs3176326 | 40050429 | Atrial fibrillation | 1E-34 |
| Prominent T-wave | 6:36679512:A:G | rs3176326 | 40195560 | Heart failure | 4E-57 |
| Prominent T-wave | 6:36679512:A:G | rs3176326 | 36918541 | Frontal QRS-T angle | 3E-18 |
| Prominent T-wave | 6:36679512:A:G | rs3176326 | 36050321 | QRS duration | 3E-173 |
| Prominent T-wave | 6:36679512:A:G | rs3176326 | 36653681 | Atrial fibrillation | 7E-20 |
| Prominent T-wave | 6:36679512:A:G | rs3176326 | 36050321 | QT interval | 9E-9 |
| Prominent T-wave | 6:36679512:A:G | rs3176326 | 36050321 | JT interval | 4E-81 |
| Prominent T-wave | 6:36679512:A:G | rs3176326 | 35872910 | Cardioembolic stroke (MTAG) | 5E-13 |
| Prominent T-wave | 6:36679512:A:G | rs3176326 | 35872910 | Atrial fibrillation (MTAG) | 5E-14 |
| Prominent T-wave | 6:36679512:A:G | rs3176326 | 39543113 | End-diastolic bi-ventricular shape (principal component 3) | 1E-8 |
| Prominent T-wave | 6:36679512:A:G | rs3176326 | 39572784 | Dilated cardiomyopathy (MTAG) | 3E-19 |
| Prominent T-wave | 6:36679512:A:G | rs3176326 | 39024449 | Heart failure with reduced EF [Systolic or combined heart failure] (PheCode 428.3) | 7E-34 |
| Prominent T-wave | 6:36679512:A:G | rs3176326 | 39024449 | Congestive heart failure; nonhypertensive (PheCode 428) | 7E-29 |
| Prominent T-wave | 6:36679512:A:G | rs3176326 | 39024449 | Congestive heart failure (CHF) NOS (PheCode 428.1) | 3E-25 |
| Prominent T-wave | 6:36679512:A:G | rs3176326 | 39024449 | Premature beats (PheCode 427.6) | 3E-20 |
| Prominent T-wave | 6:36679512:A:G | rs3176326 | 39024449 | pro-brain natriuretic peptide (proBNP, mean, inv-norm transformed) | 7E-12 |
| Prominent T-wave | 6:36679512:A:G | rs3176326 | 39024449 | pro-brain natriuretic peptide (proBNP, minimum, inv-norm transformed) | 3E-15 |
| Prominent T-wave | 6:36679512:A:G | rs3176326 | 39024449 | Cardiomyopathy (PheCode 425) | 3E-27 |
| Prominent T-wave | 6:36679512:A:G | rs3176326 | 39024449 | Primary/intrinsic cardiomyopathies (PheCode 425.1) | 3E-28 |
| Prominent T-wave | 6:36679512:A:G | rs3176326 | 39024449 | Cardiac defibrillator in situ (PheCode 426.92) | 1E-18 |
| Prominent T-wave | 6:36679512:A:G | rs3176326 | 39024449 | Atrial fibrillation and flutter (PheCode 427.2) | 2E-22 |
| Prominent T-wave | 6:36679512:A:G | rs3176326 | 39024449 | Atrial fibrillation (PheCode 427.21) | 1E-22 |
| Prominent T-wave | 6:36679512:A:G | rs3176326 | 39966646 | Hypertrophic cardiomyopathy | 3E-24 |
| Prominent T-wave | 6:36679512:A:G | rs3176326 | 39966646 | Hypertrophic cardiomyopathy (MTAG) | 9E-45 |
| Prominent T-wave | 6:36679512:A:G | rs3176326 | 39966646 | Hypertrophic cardiomyopathy (sarcomere-negative) | 3E-20 |
| Prominent T-wave | 7:116546187:A:G | rs3807989 | 39024449 | Atrial flutter (PheCode 427.22) | 6E-18 |
| Prominent T-wave | 7:116546187:A:G | rs3807989 | 30012220 | QRS duration | 2E-31 |
| Prominent T-wave | 7:116546187:A:G | rs3807989 | 39024449 | Encounter for long-term (current) use of anticoagulants (PheCode 286.2) | 7E-17 |
| Prominent T-wave | 7:116546187:A:G | rs3807989 | 38459180 | Pulse pressure | 1E-9 |
| Prominent T-wave | 7:116546187:A:G | rs3807989 | 20062063 | Electrocardiographic traits | 7E-13 |
| Prominent T-wave | 7:116546187:A:G | rs3807989 | 22544366 | Atrial fibrillation | 4E-12 |
| Prominent T-wave | 7:116546187:A:G | rs3807989 | 29874175 | QT interval | 4E-12 |
| Prominent T-wave | 7:116546187:A:G | rs3807989 | 20062060 | PR interval | 4E-28 |

| | | | | | |
|---|---|---|---|---|---|
| Prominent T-wave | 7:116546187:A:G | rs3807989 | 39024449 | Atrial fibrillation and flutter (PheCode 427.2) | 4E-52 |
| Prominent T-wave | 7:116546187:A:G | rs3807989 | 39024449 | Atrial flutter (PheCode 427.22) | 7E-16 |
| Prominent T-wave | 7:116546187:A:G | rs3807989 | 32439900 | PR interval | 3E-194 |
| Prominent T-wave | 7:116546187:A:G | rs3807989 | 32602732 | Electrocardiographic traits (multivariate) | 1E-11 |
| Prominent T-wave | 7:116546187:A:G | rs3807989 | 25055868 | Electrocardiographic traits | 2E-6 |
| Prominent T-wave | 7:116546187:A:G | rs3807989 | 40050429 | Atrial fibrillation | 3E-116 |
| Prominent T-wave | 7:116546187:A:G | rs3807989 | 24850809 | PR segment duration | 5E-12 |
| Prominent T-wave | 7:116546187:A:G | rs3807989 | 39024449 | Cardiac dysrhythmias (PheCode 427) | 3E-30 |
| Prominent T-wave | 7:116546187:A:G | rs3807989 | 39024449 | Atrial fibrillation (PheCode 427.21) | 2E-75 |
| Prominent T-wave | 7:116546187:A:G | rs3807989 | 37105979 | ECG latent space | 1E-11 |
| Prominent T-wave | 7:116546187:A:G | rs3807989 | 30046033 | PR interval | 9E-69 |
| Prominent T-wave | 7:116546187:A:G | rs3807989 | 32439900 | PR interval | 6E-15 |
| Prominent T-wave | 7:116546187:A:G | rs3807989 | 39024449 | Atrial fibrillation and flutter (PheCode 427.2) | 1E-75 |
| Prominent T-wave | 7:116546187:A:G | rs3807989 | 39024449 | Encounter for long-term (current) use of anticoagulants (PheCode 286.2) | 2E-20 |
| Prominent T-wave | 7:116546187:A:G | rs3807989 | 30012220 | QRS duration | 3E-18 |
| Prominent T-wave | 7:116546187:A:G | rs3807989 | 40645996 | Atrial fibrillation | 2E-168 |
| Prominent T-wave | 7:116546187:A:G | rs3807989 | 37105979 | ECG cardiac MRI latent space | 2E-16 |
| Prominent T-wave | 7:116546187:A:G | rs3807989 | 31217584 | PR interval | 7E-21 |
| Prominent T-wave | 7:116546187:A:G | rs3807989 | 29127183 | PR interval | 2E-18 |
| Prominent T-wave | 7:116546187:A:G | rs3807989 | 40645996 | Atrial fibrillation | 1E-187 |
| Prominent T-wave | 7:116546187:A:G | rs3807989 | 35872910 | Cardioembolic stroke (MTAG) | 3E-39 |
| Prominent T-wave | 7:116546187:A:G | rs3807989 | 39024449 | Paroxysmal tachycardia, unspecified (PheCode 427.1) | 2E-13 |
| Prominent T-wave | 7:116546187:A:G | rs3807989 | 34594039 | Pulse pressure | 4E-12 |
| Prominent T-wave | 7:35410168:A:C | rs2893507 | 40436827 | Albumin levels | 2E-8 |
| Prominent T-wave | 7:35410168:A:C | rs2893507 | 38507016 | S amplitude of combined wave in lead V4 | 3E-10 |
| Prominent T-wave | 8:70176782:C:T | rs10504469 | 40050429 | Atrial fibrillation | 1E-10 |
| Wide-QRS | 10:90933846:C:T | rs57383363 | 36050321 | QRS duration | 9E-20 |
| Wide-QRS | 10:90933846:C:T | rs57383363 | 36050321 | QRS duration | 9E-20 |
| Wide-QRS | 12:24507028:A:G | rs7304608 | 36918541 | Spatial QRS-T angle | 5E-13 |
| Wide-QRS | 13:73935209:A:G | rs7992314 | 31607149 | T wave morphology restitution during recovery from exercise (MTAG) | 3E-8 |
| Wide-QRS | 13:73935209:A:G | rs7992314 | 38180560 | 12-lead ECG morphology phenotype | 5E-11 |
| Wide-QRS | 13:73935209:A:G | rs7992314 | 31607149 | T wave morphology restitution during recovery from exercise | 6E-8 |
| Wide-QRS | 13:73935209:A:G | rs7992314 | 31607149 | T wave morphology restitution during recovery from exercise | 6E-8 |
| Wide-QRS | 13:73935209:A:G | rs7992314 | 31607149 | T wave morphology restitution during recovery from exercise (MTAG) | 3E-8 |
| Wide-QRS | 13:73935209:A:G | rs7992314 | 38180560 | 12-lead ECG morphology phenotype | 5E-11 |
| Wide-QRS | 14:23435779:C:T | rs2754171 | 32439900 | PR interval | 5E-55 |
| Wide-QRS | 16:58551465:A:C | rs7184114 | 34594039 | Platelet count | 6E-9 |
| Wide-QRS | 16:58551465:A:C | rs7184114 | 40436827 | Systolic blood pressure | 3E-9 |
| Wide-QRS | 16:58551465:A:C | rs7184114 | 28540026 | Autism spectrum disorder or schizophrenia | 2E-8 |
| Wide-QRS | 16:58551465:A:C | rs7184114 | 28540026 | Autism spectrum disorder or schizophrenia | 2E-8 |
| Wide-QRS | 16:58551465:A:C | rs7184114 | 34594039 | Platelet count | 6E-9 |
| Wide-QRS | 16:58551465:A:C | rs7184114 | 40436827 | Systolic blood pressure | 3E-9 |
| Wide-QRS | 17:55310516:A:T | rs17817923 | 39966646 | Hypertrophic cardiomyopathy (MTAG) | 6E-13 |
| Wide-QRS | 18:44859921:C:T | rs991014 | 27577874 | QRS duration | 1E-12 |
| Wide-QRS | 18:44859921:C:T | rs991014 | 27577874 | QRS duration | 6E-10 |
| Wide-QRS | 18:44859921:C:T | rs991014 | 27659466 | QRS duration | 2E-14 |
| Wide-QRS | 2:178975161:A:G | rs10497529 | 34753499 | Cardiorespiratory fitness (vo2 max) | 1E-11 |
| Wide-QRS | 2:178975161:A:G | rs10497529 | 39024449 | heart rate (HR, maximum, inv-normal transformed) | 1E-18 |
| Wide-QRS | 2:178975161:A:G | rs10497529 | 37105979 | ECG cardiac MRI latent space | 4E-24 |
| Wide-QRS | 2:178975161:A:G | rs10497529 | 39024449 | heart rate (HR, maximum, inv-normal transformed) | 8E-15 |
| Wide-QRS | 2:178975161:A:G | rs10497529 | 38689001 | Pulse pressure | 5E-15 |
| Wide-QRS | 2:178975161:A:G | rs10497529 | 39789286 | Pulse rate (UKB data field 102) | 9E-56 |
| Wide-QRS | 2:178975161:A:G | rs10497529 | 27798624 | Resting heart rate | 1E-22 |
| Wide-QRS | 2:178975161:A:G | rs10497529 | 39024449 | heart rate (HR, maximum, inv-normal transformed) | 3E-102 |
| Wide-QRS | 2:178975161:A:G | rs10497529 | 29769521 | Resting heart rate | 5E-15 |
| Wide-QRS | 2:178975161:A:G | rs10497529 | 36376295 | Heart failure (multivariate analysis) | 2E-11 |
| Wide-QRS | 2:178975161:A:G | rs10497529 | 38689001 | Diastolic blood pressure | 2E-9 |
| Wide-QRS | 2:178975161:A:G | rs10497529 | 29769521 | Heart rate response to exercise | 3E-9 |
| Wide-QRS | 2:178975161:A:G | rs10497529 | 36944631 | Left ventricular mass indexed by body surface area | 2E-9 |
| Wide-QRS | 2:178975161:A:G | rs10497529 | 37105979 | Cardiac MRI latent space | 1E-10 |
| Wide-QRS | 2:178975161:A:G | rs10497529 | 27798624 | Resting heart rate | 1E-22 |
| Wide-QRS | 2:178975161:A:G | rs10497529 | 29769521 | Heart rate response to exercise | 3E-9 |
| Wide-QRS | 2:178975161:A:G | rs10497529 | 29769521 | Resting heart rate | 5E-15 |
| Wide-QRS | 2:178975161:A:G | rs10497529 | 34753499 | Cardiorespiratory fitness (vo2 max) | 1E-11 |
| Wide-QRS | 2:178975161:A:G | rs10497529 | 39024449 | heart rate (HR, maximum, inv-normal transformed) | 1E-18 |
| Wide-QRS | 2:178975161:A:G | rs10497529 | 39024449 | heart rate (HR, maximum, inv-normal transformed) | 8E-15 |
| Wide-QRS | 2:178975161:A:G | rs10497529 | 37105979 | ECG cardiac MRI latent space | 4E-24 |
| Wide-QRS | 2:178975161:A:G | rs10497529 | 37105979 | Cardiac MRI latent space | 1E-10 |
| Wide-QRS | 2:178975161:A:G | rs10497529 | 38689001 | Diastolic blood pressure | 2E-9 |
| Wide-QRS | 2:178975161:A:G | rs10497529 | 38689001 | Pulse pressure | 5E-15 |
| Wide-QRS | 2:178975161:A:G | rs10497529 | 36944631 | Left ventricular mass indexed by body surface area | 2E-9 |
| Wide-QRS | 2:178975161:A:G | rs10497529 | 36376295 | Heart failure (multivariate analysis) | 2E-11 |
| Wide-QRS | 2:178975161:A:G | rs10497529 | 39024449 | heart rate (HR, maximum, inv-normal transformed) | 3E-102 |
| Wide-QRS | 2:178975161:A:G | rs10497529 | 39789286 | Pulse rate (UKB data field 102) | 9E-56 |
| Wide-QRS | 2:36875106:A:G | rs17496249 | 37277458 | Multi-trait sum score | 3E-9 |
| Wide-QRS | 2:36875106:A:G | rs17496249 | 38890310 | Regional cortical thickness (parstriangularis) | 8E-9 |
| Wide-QRS | 2:36875106:A:G | rs17496249 | 36376304 | Triglyceride levels (MTAG) | 1E-8 |
| Wide-QRS | 2:36875106:A:G | rs17496249 | 32439900 | PR interval | 1E-23 |
| Wide-QRS | 2:36875106:A:G | rs17496249 | 34594039 | Triglycerides | 2E-13 |
| Wide-QRS | 2:36875106:A:G | rs17496249 | 33097823 | Appendicular lean mass | 7E-11 |
| Wide-QRS | 2:36875106:A:G | rs17496249 | 32439900 | PR interval | 6E-23 |
| Wide-QRS | 2:36875106:A:G | rs17496249 | 32154731 | Triglyceride levels | 5E-9 |
| Wide-QRS | 2:36875106:A:G | rs17496249 | 40097784 | Volume of left lateral nucleus | 8E-9 |
| Wide-QRS | 2:36875106:A:G | rs17496249 | 37391117 | Cortical nucleus volume | 1E-9 |
| Wide-QRS | 3:172056811:C:G | rs17460016 | 37105979 | ECG cardiac MRI latent space | 6E-17 |
| Wide-QRS | 3:172056811:C:G | rs17460016 | 37105979 | ECG cardiac MRI latent space | 6E-17 |
| Wide-QRS | 3:38562004:G:GGGGCACACAGAGT | rs138324148 | 23463857 | Electrocardiographic conduction measures | 3E-20 |
| Wide-QRS | 3:38642906:A:T | rs6773331 | 36587059 | Cardiovascular delta age (difference between ECG-predicted and chronological age) | 9E-9 |
| Wide-QRS | 3:38733833:C:G | rs9874436 | 37400433 | Cardiorespiratory fitness | 7E-11 |
| Wide-QRS | 4:113507558:C:T | rs55754224 | 36653681 | Atrial fibrillation | 4E-15 |
| Wide-QRS | 4:113507558:C:T | rs55754224 | 39537608 | Atrial fibrillation (MTAG) | 6E-13 |
| Wide-QRS | 4:113507558:C:T | rs55754224 | 35697868 | Right ventricular end systolic volume | 7E-8 |
| Wide-QRS | 4:113507558:C:T | rs55754224 | 35872910 | Atrial fibrillation (MTAG) | 1E-13 |
| Wide-QRS | 4:113507558:C:T | rs55754224 | 40195560 | Heart failure | 1E-13 |
| Wide-QRS | 4:113507558:C:T | rs55754224 | 38507016 | R amplitude of combined wave in lead V2 | 3E-10 |
| Wide-QRS | 4:113507558:C:T | rs55754224 | 29892015 | Atrial fibrillation | 9E-9 |
| Wide-QRS | 4:113507558:C:T | rs55754224 | 35872910 | Cardioembolic stroke (MTAG) | 5E-11 |
| Wide-QRS | 4:113507558:C:T | rs55754224 | 29892015 | Atrial fibrillation | 2E-9 |
| Wide-QRS | 5:173047352:C:T | rs13165855 | 20062060 | PR interval | 9E-13 |
| Wide-QRS | 5:173217014:C:T | rs12652726 | 32916098 | Electrocardiogram morphology (amplitude at temporal datapoints) | 1E-16 |
| Wide-QRS | 5:173217014:C:T | rs12652726 | 37105979 | Cardiac MRI latent space | 1E-8 |
| Wide-QRS | 5:173217014:C:T | rs12652726 | 39024449 | heart rate (HR, minimum, inv-normal transformed) | 3E-24 |
| Wide-QRS | 5:173217014:C:T | rs12652726 | 32916098 | Electrocardiogram morphology (amplitude at temporal datapoints) | 7E-10 |
| Wide-QRS | 6:36679512:A:G | rs3176326 | 39024449 | Congestive heart failure (CHF) NOS (PheCode 428.1) | 3E-25 |
| Wide-QRS | 6:36679512:A:G | rs3176326 | 36050321 | QRS duration | 3E-173 |
| Wide-QRS | 6:36679512:A:G | rs3176326 | 39024449 | Atrial flutter (PheCode 427.22) | 1E-15 |
| Wide-QRS | 6:36679512:A:G | rs3176326 | 39024449 | pro-brain natriuretic peptide (proBNP, minimum, inv-norm transformed) | 3E-15 |
| Wide-QRS | 6:36679512:A:G | rs3176326 | 36050321 | QT interval | 9E-9 |
| Wide-QRS | 6:36679512:A:G | rs3176326 | 39966646 | Hypertrophic cardiomyopathy | 3E-24 |
| Wide-QRS | 6:36679512:A:G | rs3176326 | 39024449 | pro-brain natriuretic peptide (proBNP, mean, inv-norm transformed) | 7E-12 |
| Wide-QRS | 6:36679512:A:G | rs3176326 | 39024449 | Cardiomyopathy (PheCode 425) | 2E-23 |
| Wide-QRS | 6:36679512:A:G | rs3176326 | 37105979 | Cardiac MRI latent space | 1E-15 |
| Wide-QRS | 6:36679512:A:G | rs3176326 | 33495597 | Hypertrophic cardiomyopathy (sarcomere negative) | 1E-8 |
| Wide-QRS | 6:36679512:A:G | rs3176326 | 29892015 | Atrial fibrillation | 8E-11 |
| Wide-QRS | 6:36679512:A:G | rs3176326 | 39024449 | Atrial fibrillation and flutter (PheCode 427.2) | 3E-33 |
| Wide-QRS | 6:36679512:A:G | rs3176326 | 36918541 | Frontal QRS-T angle | 3E-18 |
| Wide-QRS | 6:36679512:A:G | rs3176326 | 39966646 | Hypertrophic cardiomyopathy (sarcomere-negative) | 3E-20 |

| | | | | | |
|---|---|---|---|---|---|
| Wide-QRS | 6:36679512:A:G | rs3176326 | 35872910 | Cardioembolic stroke (MTAG) | 5E-13 |
| Wide-QRS | 6:36679512:A:G | rs3176326 | 30061737 | Atrial fibrillation | 1E-13 |
| Wide-QRS | 6:36679512:A:G | rs3176326 | 39966646 | Hypertrophic cardiomyopathy (MTAG) | 9E-45 |
| Wide-QRS | 6:36679512:A:G | rs3176326 | 39024449 | Heart failure with reduced EF [Systolic or combined heart failure] (PheCode 428.3) | 7E-34 |
| Wide-QRS | 6:36679512:A:G | rs3176326 | 30679814 | QRS duration | 4E-25 |
| Wide-QRS | 6:36679512:A:G | rs3176326 | 35872910 | Atrial fibrillation (MTAG) | 5E-14 |
| Wide-QRS | 6:36679512:A:G | rs3176326 | 36050321 | JT interval | 4E-81 |
| Wide-QRS | 6:36679512:A:G | rs3176326 | 39024449 | Congestive heart failure; nonhypertensive (PheCode 428) | 7E-29 |
| Wide-QRS | 6:36679512:A:G | rs3176326 | 36653681 | Atrial fibrillation | 7E-20 |
| Wide-QRS | 6:36679512:A:G | rs3176326 | 39024449 | Atrial fibrillation (PheCode 427.21) | 2E-31 |
| Wide-QRS | 6:36679512:A:G | rs3176326 | 39024449 | Congestive heart failure; nonhypertensive (PheCode 428) | 2E-33 |
| Wide-QRS | 6:36679512:A:G | rs3176326 | 40645996 | Atrial fibrillation | 1E-68 |
| Wide-QRS | 6:36679512:A:G | rs3176326 | 39024449 | Atrial fibrillation (PheCode 427.21) | 1E-22 |
| Wide-QRS | 6:36679512:A:G | rs3176326 | 39024449 | Primary/intrinsic cardiomyopathies (PheCode 425.1) | 3E-28 |
| Wide-QRS | 6:36679512:A:G | rs3176326 | 37429843 | Heart failure | 3E-22 |
| Wide-QRS | 6:36679512:A:G | rs3176326 | 32602732 | Electrocardiographic traits (multivariate) | 1E-11 |
| Wide-QRS | 6:36679512:A:G | rs3176326 | 39024449 | Primary/intrinsic cardiomyopathies (PheCode 425.1) | 2E-24 |
| Wide-QRS | 6:36679512:A:G | rs3176326 | 39024449 | Premature beats (PheCode 427.6) | 2E-18 |
| Wide-QRS | 6:36679512:A:G | rs3176326 | 39572784 | Dilated cardiomyopathy (MTAG) | 3E-19 |
| Wide-QRS | 6:36679512:A:G | rs3176326 | 37105979 | ECG cardiac MRI latent space | 3E-65 |
| Wide-QRS | 6:36679512:A:G | rs3176326 | 40050429 | Atrial fibrillation | 1E-34 |
| Wide-QRS | 6:36679512:A:G | rs3176326 | 31251759 | QRS duration | 2E-19 |
| Wide-QRS | 6:36679512:A:G | rs3176326 | 39024449 | pro-brain natriuretic peptide (proBNP, minimum, inv-norm transformed) | 1E-14 |
| Wide-QRS | 6:36679512:A:G | rs3176326 | 40195560 | Heart failure | 4E-57 |
| Wide-QRS | 6:36679512:A:G | rs3176326 | 39024449 | Heart failure with reduced EF [Systolic or combined heart failure] (PheCode 428.3) | 7E-34 |
| Wide-QRS | 6:36679512:A:G | rs3176326 | 39024449 | Atrial fibrillation and flutter (PheCode 427.2) | 2E-22 |
| Wide-QRS | 6:36679512:A:G | rs3176326 | 39543113 | End-diastolic bi-ventricular shape (principal component 3) | 1E-8 |
| Wide-QRS | 6:36679512:A:G | rs3176326 | 32439900 | PR interval | 1E-12 |
| Wide-QRS | 6:36679512:A:G | rs3176326 | 39024449 | Premature beats (PheCode 427.6) | 3E-20 |
| Wide-QRS | 6:36679512:A:G | rs3176326 | 39537608 | Atrial fibrillation (MTAG) | 5E-13 |
| Wide-QRS | 6:36679512:A:G | rs3176326 | 37105979 | ECG latent space | 3E-54 |
| Wide-QRS | 6:36679512:A:G | rs3176326 | 39024449 | Congestive heart failure (CHF) NOS (PheCode 428.1) | 1E-25 |
| Wide-QRS | 6:36679512:A:G | rs3176326 | 39024449 | Cardiomyopathy (PheCode 425) | 3E-27 |
| Wide-QRS | 6:36679512:A:G | rs3176326 | 33495597 | Hypertrophic cardiomyopathy | 2E-11 |
| Wide-QRS | 6:36679512:A:G | rs3176326 | 39024449 | Cardiac defibrillator in situ (PheCode 426.92) | 1E-18 |
| Wide-QRS | 6:36679512:A:G | rs3176326 | 39537608 | Atrial fibrillation (MTAG) | 5E-13 |
| Wide-QRS | 6:36679512:A:G | rs3176326 | 40645996 | Atrial fibrillation | 1E-68 |
| Wide-QRS | 6:36679512:A:G | rs3176326 | 29892015 | Atrial fibrillation | 8E-11 |
| Wide-QRS | 6:36679512:A:G | rs3176326 | 30679814 | QRS duration | 4E-25 |
| Wide-QRS | 6:36679512:A:G | rs3176326 | 30061737 | Atrial fibrillation | 1E-13 |
| Wide-QRS | 6:36679512:A:G | rs3176326 | 33495597 | Hypertrophic cardiomyopathy | 2E-11 |
| Wide-QRS | 6:36679512:A:G | rs3176326 | 33495597 | Hypertrophic cardiomyopathy (sarcomere negative) | 1E-8 |
| Wide-QRS | 6:36679512:A:G | rs3176326 | 31251759 | QRS duration | 2E-19 |
| Wide-QRS | 6:36679512:A:G | rs3176326 | 39024449 | pro-brain natriuretic peptide (proBNP, minimum, inv-norm transformed) | 1E-14 |
| Wide-QRS | 6:36679512:A:G | rs3176326 | 37429843 | Heart failure | 3E-22 |
| Wide-QRS | 6:36679512:A:G | rs3176326 | 39024449 | Atrial fibrillation and flutter (PheCode 427.2) | 3E-33 |
| Wide-QRS | 6:36679512:A:G | rs3176326 | 39024449 | Atrial flutter (PheCode 427.22) | 1E-15 |
| Wide-QRS | 6:36679512:A:G | rs3176326 | 39024449 | Cardiomyopathy (PheCode 425) | 2E-23 |
| Wide-QRS | 6:36679512:A:G | rs3176326 | 39024449 | Primary/intrinsic cardiomyopathies (PheCode 425.1) | 2E-24 |
| Wide-QRS | 6:36679512:A:G | rs3176326 | 39024449 | Congestive heart failure; nonhypertensive (PheCode 428) | 2E-33 |
| Wide-QRS | 6:36679512:A:G | rs3176326 | 39024449 | Congestive heart failure (CHF) NOS (PheCode 428.1) | 1E-25 |
| Wide-QRS | 6:36679512:A:G | rs3176326 | 39024449 | Heart failure with reduced EF [Systolic or combined heart failure] (PheCode 428.3) | 7E-34 |
| Wide-QRS | 6:36679512:A:G | rs3176326 | 39024449 | Atrial fibrillation (PheCode 427.21) | 2E-31 |
| Wide-QRS | 6:36679512:A:G | rs3176326 | 39024449 | Premature beats (PheCode 427.6) | 2E-18 |
| Wide-QRS | 6:36679512:A:G | rs3176326 | 32439900 | PR interval | 1E-12 |
| Wide-QRS | 6:36679512:A:G | rs3176326 | 32602732 | Electrocardiographic traits (multivariate) | 1E-11 |
| Wide-QRS | 6:36679512:A:G | rs3176326 | 37105979 | ECG cardiac MRI latent space | 3E-65 |
| Wide-QRS | 6:36679512:A:G | rs3176326 | 37105979 | Cardiac MRI latent space | 1E-15 |
| Wide-QRS | 6:36679512:A:G | rs3176326 | 37105979 | ECG latent space | 3E-54 |
| Wide-QRS | 6:36679512:A:G | rs3176326 | 40050429 | Atrial fibrillation | 1E-34 |
| Wide-QRS | 6:36679512:A:G | rs3176326 | 40195560 | Heart failure | 4E-57 |
| Wide-QRS | 6:36679512:A:G | rs3176326 | 36918541 | Frontal QRS-T angle | 3E-18 |
| Wide-QRS | 6:36679512:A:G | rs3176326 | 36050321 | QRS duration | 3E-173 |
| Wide-QRS | 6:36679512:A:G | rs3176326 | 36653681 | Atrial fibrillation | 7E-20 |
| Wide-QRS | 6:36679512:A:G | rs3176326 | 36050321 | QT interval | 9E-9 |
| Wide-QRS | 6:36679512:A:G | rs3176326 | 36050321 | JT interval | 4E-81 |
| Wide-QRS | 6:36679512:A:G | rs3176326 | 35872910 | Cardioembolic stroke (MTAG) | 5E-13 |
| Wide-QRS | 6:36679512:A:G | rs3176326 | 35872910 | Atrial fibrillation (MTAG) | 5E-14 |
| Wide-QRS | 6:36679512:A:G | rs3176326 | 39543113 | End-diastolic bi-ventricular shape (principal component 3) | 1E-8 |
| Wide-QRS | 6:36679512:A:G | rs3176326 | 39572784 | Dilated cardiomyopathy (MTAG) | 3E-19 |
| Wide-QRS | 6:36679512:A:G | rs3176326 | 39024449 | Heart failure with reduced EF [Systolic or combined heart failure] (PheCode 428.3) | 7E-34 |
| Wide-QRS | 6:36679512:A:G | rs3176326 | 39024449 | Congestive heart failure; nonhypertensive (PheCode 428) | 7E-29 |
| Wide-QRS | 6:36679512:A:G | rs3176326 | 39024449 | Congestive heart failure (CHF) NOS (PheCode 428.1) | 3E-25 |
| Wide-QRS | 6:36679512:A:G | rs3176326 | 39024449 | Premature beats (PheCode 427.6) | 3E-20 |
| Wide-QRS | 6:36679512:A:G | rs3176326 | 39024449 | pro-brain natriuretic peptide (proBNP, mean, inv-norm transformed) | 7E-12 |
| Wide-QRS | 6:36679512:A:G | rs3176326 | 39024449 | pro-brain natriuretic peptide (proBNP, minimum, inv-norm transformed) | 3E-15 |
| Wide-QRS | 6:36679512:A:G | rs3176326 | 39024449 | Cardiomyopathy (PheCode 425) | 3E-27 |
| Wide-QRS | 6:36679512:A:G | rs3176326 | 39024449 | Primary/intrinsic cardiomyopathies (PheCode 425.1) | 3E-28 |
| Wide-QRS | 6:36679512:A:G | rs3176326 | 39024449 | Cardiac defibrillator in situ (PheCode 426.92) | 1E-18 |
| Wide-QRS | 6:36679512:A:G | rs3176326 | 39024449 | Atrial fibrillation and flutter (PheCode 427.2) | 2E-22 |
| Wide-QRS | 6:36679512:A:G | rs3176326 | 39024449 | Atrial fibrillation (PheCode 427.21) | 1E-22 |
| Wide-QRS | 6:36679512:A:G | rs3176326 | 39966646 | Hypertrophic cardiomyopathy | 3E-24 |
| Wide-QRS | 6:36679512:A:G | rs3176326 | 39966646 | Hypertrophic cardiomyopathy (MTAG) | 9E-45 |
| Wide-QRS | 6:36679512:A:G | rs3176326 | 39966646 | Hypertrophic cardiomyopathy (sarcomere-negative) | 3E-20 |
| Wide-QRS | 7:46595000:C:G | rs2345701 | 31761296 | Appendicular lean mass | 9E-10 |
| Wide-QRS | 7:46595000:C:G | rs2345701 | 30593698 | Fat-free mass | 8E-6 |
| Wide-QRS | 7:46595000:C:G | rs2345701 | 30593698 | Fat-free mass | 2E-8 |
| Wide-QRS | 7:46595000:C:G | rs2345701 | 27659466 | QRS duration | 5E-9 |
| Wide-QRS | 8:11922131:A:G | rs13265989 | 33495596 | Dilated cardiomyopathy (MTAG) | 5E-9 |
| Wide-QRS | 8:11922131:A:G | rs13265989 | 34021172 | Waist-hip index | 2E-9 |
| Wide-QRS | 8:11922131:A:G | rs13265989 | 34021172 | Waist-to-hip ratio adjusted for BMI | 7E-9 |

SNP, single-nucleotide polymorphism. Chr, chromosome. BP, base position. PMID, Pubmed ID. P-value is the P-value reported in summary statistics of the reported study. Color blue highlights the signals not associated with

**Supplementary Table 13. GWAS catalog results for lead and secondary variants not previously associated with ECG traits**

| Phenotype | SNP | Rsid | Disease / Trait | Region | P-Value |
|---|---|---|---|---|---|
| Deep S-wave | 1:3345694:C:T | rs7544315 | Left ventricular end diastole inferoseptal wall thickness | 1p36.32 | 4.00E-13 |
| Deep S-wave | 10:90927368:C:G | rs7909942 | Left atrial maximum volume | 10q23.31 | 4.00E-08 |
| Deep S-wave | 18:22079043:A:G | rs9966969 | Myocardial infarction | 18q11.2 | 5.00E-06 |
| Deep S-wave | 20:35206575:A:G | rs6060308 | Hip circumference adjusted for BMI | 20q11.22 | 9.00E-09 |
| Deep S-wave | 20:35206575:A:G | rs6060308 | Multi-trait sex score | 20q11.22 | 5.00E-12 |
| Deep S-wave | 20:35206575:A:G | rs6060308 | Appendicular lean mass | 20q11.22 | 2.00E-14 |
| Deep S-wave | 20:35206575:A:G | rs6060308 | Educational attainment (years of education) | 20q11.22 | 2.00E-09 |
| Deep S-wave | 20:35206575:A:G | rs6060308 | Educational attainment (MTAG) | 20q11.22 | 2.00E-10 |
| Deep S-wave | 20:35206575:A:G | rs6060308 | Appendicular lean mass | 20q11.22 | 2.00E-14 |
| Deep S-wave | 20:35206575:A:G | rs6060308 | Hip circumference adjusted for BMI | 20q11.22 | 9.00E-09 |
| Deep S-wave | 20:35206575:A:G | rs6060308 | Educational attainment (MTAG) | 20q11.22 | 2.00E-10 |
| Deep S-wave | 20:35206575:A:G | rs6060308 | Educational attainment (years of education) | 20q11.22 | 2.00E-09 |
| Deep S-wave | 20:35206575:A:G | rs6060308 | Multi-trait sex score | 20q11.22 | 5.00E-12 |
| Deep S-wave | 20:35206575:A:G | rs6060308 | Pulmonary heart disease (PheCode 415) | 20q11.22 | 3.00E-15 |
| Deep S-wave | 3:184723075:C:T | rs9833109 | Male-pattern baldness | 3q27.1 | 2.00E-08 |
| Deep S-wave | 3:184723075:C:T | rs9833109 | Facial morphology traits (59 NSCL/P endophenotypic segments) | 3q27.1 | 2.00E-08 |
| Deep S-wave | 3:184723075:C:T | rs9833109 | Mortality in COVID-19 | 3q27.1 | 7.00E-06 |
| Deep S-wave | 6:7520632:A:AACT | rs10689574 | Systolic blood pressure | 6p24.3 | 6.00E-06 |
| Deep S-wave | 8:105648431:C:T | rs111949244 | VEGFA protein levels | 8q23.1 | 2.00E-15 |
| Deep S-wave | 8:8684610:C:T | rs71537846 | Supranormal left ventricular ejection fraction | 8p23.1 | 2.00E-08 |
| Ventricular heterogeneity | 11:65592439:C:T | rs4787 | Cholesterol to total lipids ratio in large LDL | 11q13.1 | 2.00E-08 |
| Ventricular heterogeneity | 11:65592439:C:T | rs4787 | Coronary artery disease | 11q13.1 | 3.00E-10 |
| Ventricular heterogeneity | 16:959667:A:G | rs11248957 | Dilated cardiomyopathy | 16p13.3 | 5.00E-06 |
| Ventricular heterogeneity | 2:178857204:A:T | rs76580576 | End-diastolic bi-ventricular shape (principal component 1) | 2q31.2 | 2.00E-15 |
| Prominent T-wave | 1:156436589:C:G | rs11264483 | Body mass index | 1q22 | 4.00E-12 |
| Prominent T-wave | 1:156436589:C:G | rs11264483 | Body mass index | 1q22 | 2.00E-17 |
| Prominent T-wave | 1:156436589:C:G | rs11264483 | Body mass index | 1q22 | 4.00E-12 |
| Prominent T-wave | 1:156436589:C:G | rs11264483 | Body mass index | 1q22 | 2.00E-17 |
| Prominent T-wave | 1:156436589:C:G | rs11264483 | Eotaxin level in Chronic kidney disease with hypertension and no diabetes (5301_7) | 1q22 | 2.00E-15 |
| Prominent T-wave | 1:228763381:A:G | rs4654652 | Height | 1q42.13 | 1.00E-09 |
| Prominent T-wave | 1:228763381:A:G | rs4654652 | [illegible]crued duration of remission in mepolizumab-treated eosinophilic granulomatosis with polyang[illegible] | 1q42.13 | 4.00E-07 |
| Prominent T-wave | 1:228763381:A:G | rs4654652 | Chronic lymphocytic leukemia | 1q42.13 | 1.00E-10 |
| Prominent T-wave | 1:9441433:A:G | rs9662546 | Height | 1p36.22 | 7.00E-27 |
| Prominent T-wave | 1:9441433:A:G | rs9662546 | Height | 1p36.22 | 9.00E-08 |
| Prominent T-wave | 10:63629449:C:G | rs36000532 | Systolic blood pressure | 10q21.3 | 1.00E-09 |
| Prominent T-wave | 11:47353377:C:G | rs11039194 | Systolic blood pressure | 11p11.2 | 2.00E-17 |
| Prominent T-wave | 17:18160127:C:T | rs712273 | Red blood cell count | 17p11.2 | 5.00E-17 |
| Prominent T-wave | 17:18160127:C:T | rs712273 | Red blood cell count | 17p11.2 | 5.00E-17 |
| Prominent T-wave | 17:18160127:C:T | rs712273 | Pallidum iron levels (R2* MRI) | 17p11.2 | 1.00E-12 |
| Prominent T-wave | 18:35092872:A:G | rs497999 | Left ventricular end systole inferoseptal wall thickness | 18q12.1 | 1.00E-10 |
| Prominent T-wave | 18:35092872:A:G | rs497999 | Left ventricular wall thickness (maximal) | 18q12.1 | 3.00E-08 |
| Prominent T-wave | 18:35092872:A:G | rs497999 | Left ventricular end diastole anterospetal wall thickness | 18q12.1 | 2.00E-13 |
| Prominent T-wave | 18:35092872:A:G | rs497999 | Hypertrophic cardiomyopathy (MTAG) | 18q12.1 | 1.00E-08 |
| Prominent T-wave | 18:35092872:A:G | rs497999 | Left ventricular concentricity (left ventricular mass / left ventricular end diastolic volume) | 18q12.1 | 2.00E-08 |
| Prominent T-wave | 18:35092872:A:G | rs497999 | Left ventricular wall thickness (mean) | 18q12.1 | 8.00E-08 |
| Prominent T-wave | 18:35092872:A:G | rs497999 | Left ventricular end systole inferoseptal wall thickness | 18q12.1 | 1.00E-10 |
| Prominent T-wave | 18:35092872:A:G | rs497999 | Left ventricular end diastole anterospetal wall thickness | 18q12.1 | 2.00E-13 |
| Prominent T-wave | 18:35092872:A:G | rs497999 | Left ventricular concentricity (left ventricular mass / left ventricular end diastolic volume) | 18q12.1 | 2.00E-08 |
| Prominent T-wave | 18:35092872:A:G | rs497999 | Left ventricular wall thickness (maximal) | 18q12.1 | 3.00E-08 |
| Prominent T-wave | 18:35092872:A:G | rs497999 | Left ventricular wall thickness (mean) | 18q12.1 | 8.00E-08 |
| Prominent T-wave | 18:35092872:A:G | rs497999 | Hypertrophic cardiomyopathy (MTAG) | 18q12.1 | 1.00E-08 |
| Prominent T-wave | 4:110680831:A:G | rs2595116 | Atrial fibrillation (MTAG) | 4q25 | 3.00E-81 |
| Prominent T-wave | 4:23819105:A:G | rs2970851 | Left bundle branch block (PheCode 426.32) | 4p15.2 | 9.00E-13 |
| Prominent T-wave | 5:108884853:C:T | rs75421844 | Forced expiratory volume (baseline) | 5q21.3 | 4.00E-13 |
| Prominent T-wave | 5:108884853:C:T | rs75421844 | Body size (confirmatory factor analysis Factor 21) | 5q21.3 | 2.00E-21 |
| Prominent T-wave | 5:108884853:C:T | rs75421844 | Multi-trait sex score | 5q21.3 | 1.00E-10 |
| Prominent T-wave | 5:108884853:C:T | rs75421844 | Physical function (baseline) | 5q21.3 | 1.00E-25 |
| Prominent T-wave | 5:108884853:C:T | rs75421844 | Body size (confirmatory factor analysis Factor 21) | 5q21.3 | 2.00E-21 |
| Prominent T-wave | 5:108884853:C:T | rs75421844 | Physical function (baseline) | 5q21.3 | 1.00E-25 |
| Prominent T-wave | 5:108884853:C:T | rs75421844 | Multi-trait sex score | 5q21.3 | 1.00E-10 |
| Prominent T-wave | 5:108884853:C:T | rs75421844 | Forced expiratory volume (baseline) | 5q21.3 | 4.00E-13 |
| Prominent T-wave | 5:108884853:C:T | rs75421844 | Coronary artery disease | 5q21.3 | 1.00E-09 |
| Prominent T-wave | 8:70176782:C:T | rs10504469 | Atrial fibrillation | 8q13.3 | 1.00E-10 |
| Wide-QRS | 16:58551465:A:C | rs7184114 | Platelet count | 16q21 | 6.00E-09 |
| Wide-QRS | 16:58551465:A:C | rs7184114 | Systolic blood pressure | 16q21 | 3.00E-09 |
| Wide-QRS | 16:58551465:A:C | rs7184114 | Autism spectrum disorder or schizophrenia | 16q21 | 2.00E-08 |
| Wide-QRS | 16:58551465:A:C | rs7184114 | Autism spectrum disorder or schizophrenia | 16q21 | 2.00E-08 |
| Wide-QRS | 16:58551465:A:C | rs7184114 | Platelet count | 16q21 | 6.00E-09 |
| Wide-QRS | 16:58551465:A:C | rs7184114 | Systolic blood pressure | 16q21 | 3.00E-09 |
| Wide-QRS | 17:55310516:A:T | rs17817923 | Hypertrophic cardiomyopathy (MTAG) | 17q22 | 6.00E-13 |
| Wide-QRS | 3:38642906:A:T | rs6773331 | Cardiovascular delta age (difference between ECG-predicted and chronological age) | 3p22.2 | 9.00E-09 |
| Wide-QRS | 3:38733833:C:G | rs9874436 | Cardiorespiratory fitness | 3p22.2 | 7.00E-11 |
| Wide-QRS | 8:11922131:A:G | rs13265989 | Dilated cardiomyopathy (MTAG) | 8p23.1 | 5.00E-09 |
| Wide-QRS | 8:11922131:A:G | rs13265989 | Waist-hip index | 8p23.1 | 2.00E-09 |
| Wide-QRS | 8:11922131:A:G | rs13265989 | Waist-to-hip ratio adjusted for BMI | 8p23.1 | 7.00E-09 |

SNP, single-nucleotide polymorphism. Chr, chromosome. BP, base position. PMID, Pubmed ID. P-value is the P-value reported in summary statistics of the reported study.

**Supplementary Table 14. eQTL and colocalization results for lead and high LD variants (>0.8)**

| | GWAS study loci | | | eQTL loci | | | | | |
|---|---|---|---|---|---|---|---|---|---|
| **Phenotype** | **Panel variant GTEX ID** | **Chr** | **BP (Hg38)** | **eQTL variant ID** | **Gene** | **Tissue** | **BestCausal** | **BestCausalPP** | **PP4** |
| Deep S-wave | chr5_173216465_GC_G_b38 | 5 | 173216465 | rs35713012 | NKX2-5 | Heart_Left_Ventricle.v10.eGenes.txt.gz | 5_173216465_GC_G_b38 | 0.62 | 0.50 |
| Deep S-wave | chr18_35064292_C_T_b38 | 18 | 35090057 | rs477446 | MAPRE2 | Heart_Atrial_Appendage.v10.eGenes.txt.gz | 18_35090057_T_C_b38 | 0.34 | 0.15 |
| Deep S-wave | chr2_105488399_T_C_b38 | 2 | 105488399 | rs13006682 | FHL2 | Heart_Atrial_Appendage.v10.eGenes.txt.gz | 2_105488399_T_C_b38 | 1.00 | **0.95** |
| Deep S-wave | chr2_41932448_T_C_b38 | 2 | 41929038 | rs2374390 | LINC01914 | Artery_Aorta.v10.eGenes.txt.gz | 2_41929038_T_C_b38 | 0.29 | 0.62 |
| Ventricular heterogeneity | chr1_54276094_C_T_b38 | 1 | 54276945 | rs603901 | SSBP3 | Heart_Left_Ventricle.v10.eGenes.txt.gz | 1_54276798_T_C_b38 | 0.53 | **0.90** |
| Ventricular heterogeneity | chr12_24448884_T_C_b38 | 12 | 24446644 | rs11047449 | SOX5 | Heart_Left_Ventricle.v10.eGenes.txt.gz | 12_24446644_A_G_b38 | 0.23 | **0.78** |
| Ventricular heterogeneity | chr1_54276798_T_C_b38 | 1 | 54276945 | rs590041 | SSBP3 | Heart_Atrial_Appendage.v10.eGenes.txt.gz | 1_54276798_T_C_b38 | 0.88 | **0.93** |
| Ventricular heterogeneity | chr13_73935209_G_A_b38 | 13 | 73944073 | rs7992314 | KLF12 | Heart_Atrial_Appendage.v10.eGenes.txt.gz | 13_73935209_G_A_b38 | 0.63 | **0.96** |
| Ventricular heterogeneity | chr16_945434_T_G_b38 | 16 | 959667 | rs7201247 | LMF1 | Heart_Atrial_Appendage.v10.eGenes.txt.gz | 16_945434_T_G_b38 | 0.38 | 0.50 |
| Ventricular heterogeneity | chr16_948553_C_G_b38 | 16 | 959667 | rs71382299 | LMF1 | Artery_Coronary.v10.eGenes.txt.gz | 16_952365_G_A_b38 | 0.02 | 0.46 |
| Prominent T-wave | chr19_46365128_A_G_b38 | 19 | 46346189 | rs62136106 | PPP5C | Heart_Left_Ventricle.v10.eGenes.txt.gz | 19_46365128_A_G_b38 | 0.10 | **0.81** |
| Prominent T-wave | chr6_118321105_ACT_A_b38 | 6 | 118333857 | rs10544781 | RPL29P3 | Heart_Left_Ventricle.v10.eGenes.txt.gz | 6_118333857_T_C_b38 | 0.37 | 0.07 |
| Prominent T-wave | chr18_35064292_C_T_b38 | 18 | 35092872 | rs477446 | MAPRE2 | Heart_Atrial_Appendage.v10.eGenes.txt.gz | 18_35064292_C_T_b38 | 0.29 | 0.16 |
| Prominent T-wave | chr1_111920327_TCC_T_b38 | 1 | 111920327 | rs34119223 | KCND3 | Artery_Aorta.v10.eGenes.txt.gz | 1_111920327_TCC_T_b38 | 1.00 | **0.92** |
| Prominent T-wave | chr19_46344644_C_T_b38 | 19 | 46346189 | rs62136099 | [illegible]00000269148 (SYMPK[illegible] | Artery_Aorta.v10.eGenes.txt.gz | 19_46346189_A_G_b38 | 0.13 | 0.17 |
| Wide-QRS | chr13_73935209_G_A_b38 | 13 | 73935209 | rs7992314 | KLF12 | Heart_Atrial_Appendage.v10.eGenes.txt.gz | 13_73935209_G_A_b38 | 0.76 | **0.97** |

GWAS, Genome-wide association study. eQTL, expression quantitative trait loci. LD, linkage disequilibrium. Chr, chromosome. BP, base position. MAF, effect allele frequency. SE, standard error. PP, posterior probability.

Results were considered significant when PP4 > 0.75, indicating a high probability that the same genetic variant influences both the expression of the identified protein-coding gene and the GWAS trait.

**Supplementary Table 15. HiC results for lead and high LD variants (>0.8)**

| Phenotype Score | Chr | start | end | SNV | Gene | Tissue |
|---|---|---|---|---|---|---|
| Deep S-wave | chr18 | 19630285 | 19630285 | 18:19630285:A:G | RBBP8 | Aorta |
| Deep S-wave | chr18 | 19630428 | 19630428 | 18:19630428:C:G | RBBP8 | Aorta |
| Deep S-wave | chr18 | 19630763 | 19630763 | 18:19630763:A:G | RBBP8 | Aorta |
| Deep S-wave | chr18 | 19645693 | 19645693 | 18:19645693:G:T | RBBP8 | Aorta |
| Deep S-wave | chr18 | 19646403 | 19646403 | 18:19646403:C:T | RBBP8 | Aorta |
| Deep S-wave | chr18 | 19650436 | 19650436 | 18:19650436:A:T | RBBP8 | Aorta |
| Deep S-wave | chr18 | 32670021 | 32670021 | 18:32670021:C:T | MAPRE2 | Aorta |
| Deep S-wave | chr18 | 32672836 | 32672836 | 18:32672836:A:G | MAPRE2 | Aorta |
| Deep S-wave | chr18 | 32722868 | 32722868 | 18:32722868:A:G | ZNF397 | Aorta |
| Deep S-wave | chr18 | 32722869 | 32722869 | 18:32722869:G:T | ZNF397 | Aorta |
| Deep S-wave | chr20 | 33772243 | 33772243 | 20:33772243:A:G | RBM39 | Left Ventricle |
| Deep S-wave | chr20 | 33774533 | 33774533 | 20:33774533:C:CA | RBM39 | Left Ventricle |
| Deep S-wave | chr20 | 33793159 | 33793159 | 20:33793159:A:C | TRPC4AP | Aorta |
| Deep S-wave | chr20 | 33793159 | 33793159 | 20:33793159:A:C | TRPC4AP | Left Ventricle |
| Deep S-wave | chr20 | 33794378 | 33794378 | 20:33794378:A:G | TRPC4AP | Aorta |
| Deep S-wave | chr20 | 33794378 | 33794378 | 20:33794378:A:G | TRPC4AP | Left Ventricle |
| Deep S-wave | chr3 | 38766675 | 38766675 | 3:38766675:A:G | RPSA | Aorta |
| Deep S-wave | chr3 | 38784029 | 38784029 | 3:38784029:C:T | SCN10A | Aorta |
| Deep S-wave | chr2 | 42145217 | 42145217 | 2:42145217:C:T | PKDCC | Aorta |
| Deep S-wave | chr2 | 42148519 | 42148519 | 2:42148519:C:T | PKDCC | Aorta |
| Deep S-wave | chr2 | 42149442 | 42149442 | 2:42149442:A:G | PKDCC | Aorta |
| Deep S-wave | chr2 | 42149444 | 42149444 | 2:42149444:A:G | PKDCC | Aorta |
| Deep S-wave | chr2 | 42150386 | 42150386 | 2:42150386:C:T | PKDCC | Aorta |
| Deep S-wave | chr2 | 42150524 | 42150524 | 2:42150524:C:T | PKDCC | Aorta |
| Deep S-wave | chr2 | 42151274 | 42151274 | 2:42151274:C:T | PKDCC | Aorta |
| Deep S-wave | chr2 | 42151374 | 42151374 | 2:42151374:C:T | PKDCC | Aorta |
| Deep S-wave | chr2 | 42154333 | 42154333 | 2:42154333:C:T | PKDCC | Aorta |
| Deep S-wave | chr2 | 42156178 | 42156178 | 2:42156178:C:T | PKDCC | Aorta |
| Deep S-wave | chr2 | 54894043 | 54894043 | 2:54894043:C:T | C2orf73 | Left Ventricle |
| Deep S-wave | chr2 | 54894043 | 54894043 | 2:54894043:C:T | SPTBN1 | Left Ventricle |
| Deep S-wave | chr2 | 106104856 | 106104856 | 2:106104856:C:T | FHL2 | Left Ventricle |
| Deep S-wave | chr5 | 172643118 | 172643118 | 5:172643118:A:G | ATP6V0E1 | Aorta |
| Deep S-wave | chr5 | 172643118 | 172643118 | 5:172643118:A:G | ATP6V0E1 | Left Ventricle |
| Deep S-wave | chr5 | 172643468 | 172643468 | 5:172643468:G:GC | ATP6V0E1 | Aorta |
| Deep S-wave | chr5 | 172643468 | 172643468 | 5:172643468:G:GC | ATP6V0E1 | Left Ventricle |
| Ventricular heterogeneity | chr16 | 987112 | 987112 | 16:987112:C:T | AC009041.2;SOX8;LMF1 | Aorta |
| Ventricular heterogeneity | chr16 | 987118 | 987118 | 16:987118:C:T | AC009041.2;SOX8;LMF1 | Aorta |
| Ventricular heterogeneity | chr16 | 1016607 | 1016607 | 16:1016607:G:GATAT | CAPN15 | Aorta |
| Ventricular heterogeneity | chr16 | 1016607 | 1016607 | 16:1016607:G:GATAT | SSTR5;C1QTNF8 | Right Ventricle |
| Ventricular heterogeneity | chr16 | 11691753 | 11691753 | 16:11691753:C:T | LITAF | Aorta |
| Ventricular heterogeneity | chr14 | 23908895 | 23908895 | 14:23908895:C:G | SLC22A17 | Right Ventricle |
| Ventricular heterogeneity | chr13 | 74520186 | 74520186 | 13:74520186:A:T | KLF12 | Aorta |
| Prominent T-wave | chr16 | 11681698 | 11681698 | 16:11681698:A:G | LITAF | Aorta |
| Prominent T-wave | chr17 | 18103907 | 18103907 | 17:18103907:A:G | ALKBH5 | Aorta |
| Prominent T-wave | chr17 | 18103907 | 18103907 | 17:18103907:A:G | ALKBH5 | Right Atrium |
| Prominent T-wave | chr17 | 18111868 | 18111868 | 17:18111868:A:G | ALKBH5 | Aorta |
| Prominent T-wave | chr17 | 18111868 | 18111868 | 17:18111868:A:G | ALKBH5 | Right Atrium |
| Prominent T-wave | chr17 | 18121926 | 18121926 | 17:18121926:C:T | ALKBH5 | Aorta |
| Prominent T-wave | chr17 | 18121926 | 18121926 | 17:18121926:C:T | ALKBH5 | Right Ventricle |
| Prominent T-wave | chr18 | 32670021 | 32670021 | 18:32670021:C:T | MAPRE2 | Aorta |
| Prominent T-wave | chr18 | 32672836 | 32672836 | 18:32672836:A:G | MAPRE2 | Aorta |
| Prominent T-wave | chr18 | 32722868 | 32722868 | 18:32722868:A:G | ZNF397 | Aorta |
| Prominent T-wave | chr18 | 32722869 | 32722869 | 18:32722869:G:T | ZNF397 | Aorta |
| Prominent T-wave | chr18 | 42431244 | 42431244 | 18:42431244:A:G | RIT2 | Aorta |
| Prominent T-wave | chr18 | 42431244 | 42431244 | 18:42431244:A:G | SETBP1 | Aorta |
| Prominent T-wave | chr18 | 42431244 | 42431244 | 18:42431244:A:G | SETBP1 | Right Ventricle |
| Prominent T-wave | chr18 | 42434615 | 42434615 | 18:42434615:A:G | RIT2 | Aorta |
| Prominent T-wave | chr18 | 42434615 | 42434615 | 18:42434615:A:G | SETBP1 | Aorta |
| Prominent T-wave | chr18 | 42434615 | 42434615 | 18:42434615:A:G | SETBP1 | Right Ventricle |
| Prominent T-wave | chr19 | 46878629 | 46878629 | 19:46878629:A:G | PPP5C | Aorta |
| Prominent T-wave | chr19 | 46878989 | 46878989 | 19:46878989:A:G | PPP5C | Aorta |
| Prominent T-wave | chr19 | 46882834 | 46882834 | 19:46882834:C:T | PPP5C | Aorta |
| Prominent T-wave | chr19 | 46883111 | 46883111 | 19:46883111:T:TG | PPP5C | Aorta |
| Prominent T-wave | chr19 | 46884461 | 46884461 | 19:46884461:G:GT | PPP5C | Aorta |
| Prominent T-wave | chr19 | 46886234 | 46886234 | 19:46886234:A:G | PPP5C | Aorta |

| | | | | | | |
|---|---|---|---|---|---|---|
| Prominent T-wave | chr19 | 46887199 | 46887199 | 19:46887199:A:G | PPP5C | Aorta |
| Prominent T-wave | chr19 | 46889161 | 46889161 | 19:46889161:A:G | AP2S1 | Aorta |
| Prominent T-wave | chr19 | 46889726 | 46889726 | 19:46889726:A:AG | AP2S1 | Aorta |
| Prominent T-wave | chr19 | 46891260 | 46891260 | 19:46891260:C:T | AP2S1 | Aorta |
| Prominent T-wave | chr19 | 46892118 | 46892118 | 19:46892118:C:G | AP2S1 | Aorta |
| Prominent T-wave | chr19 | 46894786 | 46894786 | 19:46894786:C:T | AP2S1 | Aorta |
| Prominent T-wave | chr11 | 47253075 | 47253075 | 11:47253075:A:T | MADD | Right Ventricle |
| Prominent T-wave | chr11 | 47253137 | 47253137 | 11:47253137:C:T | MADD | Right Ventricle |
| Prominent T-wave | chr11 | 47312045 | 47312045 | 11:47312045:C:G | MYBPC3 | Aorta |
| Prominent T-wave | chr11 | 47312045 | 47312045 | 11:47312045:C:G | MADD | Right Ventricle |
| Prominent T-wave | chr11 | 47313569 | 47313569 | 11:47313569:C:T | MYBPC3 | Aorta |
| Prominent T-wave | chr11 | 47313569 | 47313569 | 11:47313569:C:T | MADD | Right Ventricle |
| Prominent T-wave | chr11 | 47319111 | 47319111 | 11:47319111:C:T | NR1H3;ACP2 | Aorta |
| Prominent T-wave | chr11 | 47320772 | 47320772 | 11:47320772:C:T | NR1H3;ACP2 | Aorta |
| Prominent T-wave | chr11 | 47320985 | 47320985 | 11:47320985:C:T | NR1H3;ACP2 | Aorta |
| Prominent T-wave | chr11 | 47321509 | 47321509 | 11:47321509:C:T | NR1H3;ACP2 | Aorta |
| Prominent T-wave | chr11 | 47322091 | 47322091 | 11:47322091:C:T | NR1H3;ACP2 | Aorta |
| Prominent T-wave | chr11 | 47322494 | 47322494 | 11:47322494:A:AT | NR1H3;ACP2 | Aorta |
| Prominent T-wave | chr11 | 47325438 | 47325438 | 11:47325438:C:T | DDB2 | Aorta |
| Prominent T-wave | chr11 | 47325438 | 47325438 | 11:47325438:C:T | NR1H3;ACP2 | Aorta |
| Prominent T-wave | chr11 | 47325438 | 47325438 | 11:47325438:C:T | MADD | Right Ventricle |
| Prominent T-wave | chr13 | 50773790 | 50773790 | 13:50773790:C:T | RNASEH2B | Aorta |
| Prominent T-wave | chr13 | 50784735 | 50784735 | 13:50784735:C:T | RNASEH2B | Aorta |
| Prominent T-wave | chr13 | 50784735 | 50784735 | 13:50784735:C:T | RNASEH2B | Left Ventricle |
| Prominent T-wave | chr13 | 50784852 | 50784852 | 13:50784852:A:T | RNASEH2B | Aorta |
| Prominent T-wave | chr13 | 50784852 | 50784852 | 13:50784852:A:T | RNASEH2B | Left Ventricle |
| Prominent T-wave | chr13 | 50784892 | 50784892 | 13:50784892:C:T | RNASEH2B | Aorta |
| Prominent T-wave | chr13 | 50784892 | 50784892 | 13:50784892:C:T | RNASEH2B | Left Ventricle |
| Prominent T-wave | chr13 | 50786363 | 50786363 | 13:50786363:A:C | RNASEH2B | Aorta |
| Prominent T-wave | chr13 | 50786363 | 50786363 | 13:50786363:A:C | RNASEH2B | Left Ventricle |
| Prominent T-wave | chr16 | 58456774 | 58456774 | 16:58456774:C:T | NDRG4 | Left Ventricle |
| Prominent T-wave | chr16 | 58456935 | 58456935 | 16:58456935:C:T | NDRG4 | Left Ventricle |
| Prominent T-wave | chr16 | 58456936 | 58456936 | 16:58456936:C:T | NDRG4 | Left Ventricle |
| Prominent T-wave | chr16 | 58457327 | 58457327 | 16:58457327:A:C | NDRG4 | Left Ventricle |
| Prominent T-wave | chr16 | 58458445 | 58458445 | 16:58458445:C:T | NDRG4 | Left Ventricle |
| Prominent T-wave | chr1 | 61903521 | 61903521 | 1:61903521:T:TTCTGTTTGGTGTA | NFIA | Right Ventricle |
| Prominent T-wave | chr1 | 61909126 | 61909126 | 1:61909126:A:G | NFIA | Aorta |
| Prominent T-wave | chr10 | 65389209 | 65389209 | 10:65389209:C:G | JMJD1C | Aorta |
| Prominent T-wave | chr12 | 65953739 | 65953739 | 12:65953739:C:G | HMGA2 | Right Ventricle |
| Prominent T-wave | chr8 | 71082718 | 71082718 | 8:71082718:A:G | NCOA2 | Aorta |
| Prominent T-wave | chr8 | 71082718 | 71082718 | 8:71082718:A:G | RP11-382J12.1;TRAM1 | Aorta |
| Prominent T-wave | chr8 | 71088282 | 71088282 | 8:71088282:C:T | NCOA2 | Aorta |
| Prominent T-wave | chr8 | 71088282 | 71088282 | 8:71088282:C:T | RP11-382J12.1;TRAM1 | Left Ventricle |
| Prominent T-wave | chr8 | 71088282 | 71088282 | 8:71088282:C:T | RP11-382J12.1;TRAM1 | Right Ventricle |
| Prominent T-wave | chr8 | 71089017 | 71089017 | 8:71089017:C:T | NCOA2 | Aorta |
| Prominent T-wave | chr8 | 71089017 | 71089017 | 8:71089017:C:T | RP11-382J12.1;TRAM1 | Left Ventricle |
| Prominent T-wave | chr8 | 71089017 | 71089017 | 8:71089017:C:T | RP11-382J12.1;TRAM1 | Right Ventricle |
| Prominent T-wave | chr8 | 71151500 | 71151500 | 8:71151500:C:T | NCOA2 | Aorta |
| Prominent T-wave | chr8 | 71172086 | 71172086 | 8:71172086:A:G | NCOA2 | Left Ventricle |
| Prominent T-wave | chr8 | 71172086 | 71172086 | 8:71172086:A:G | RP11-382J12.1;TRAM1 | Left Ventricle |
| Prominent T-wave | chr8 | 71173383 | 71173383 | 8:71173383:C:T | NCOA2 | Left Ventricle |
| Prominent T-wave | chr8 | 71173383 | 71173383 | 8:71173383:C:T | RP11-382J12.1;TRAM1 | Left Ventricle |
| Prominent T-wave | chr8 | 71175228 | 71175228 | 8:71175228:C:T | NCOA2 | Left Ventricle |
| Prominent T-wave | chr8 | 71175228 | 71175228 | 8:71175228:C:T | RP11-382J12.1;TRAM1 | Left Ventricle |
| Prominent T-wave | chr8 | 71175861 | 71175861 | 8:71175861:A:G | NCOA2 | Left Ventricle |
| Prominent T-wave | chr8 | 71175861 | 71175861 | 8:71175861:A:G | RP11-382J12.1;TRAM1 | Left Ventricle |
| Prominent T-wave | chr8 | 71177831 | 71177831 | 8:71177831:A:T | NCOA2 | Left Ventricle |
| Prominent T-wave | chr8 | 71177831 | 71177831 | 8:71177831:A:T | RP11-382J12.1;TRAM1 | Left Ventricle |
| Prominent T-wave | chr8 | 71189342 | 71189342 | 8:71189342:A:T | NCOA2 | Aorta |
| Prominent T-wave | chr5 | 108171483 | 108171483 | 5:108171483:A:G | FBXL17 | Left Ventricle |
| Prominent T-wave | chr5 | 108174415 | 108174415 | 5:108174415:C:T | FBXL17 | Left Ventricle |
| Prominent T-wave | chr7 | 116191301 | 116191301 | 7:116191301:A:C | CAV1 | Aorta |
| Prominent T-wave | chr1 | 156406381 | 156406381 | 1:156406381:C:G | RHBG;CCT3 | Aorta |
| Prominent T-wave | chr5 | 172644017 | 172644017 | 5:172644017:C:T | ATP6V0E1 | Aorta |
| Prominent T-wave | chr5 | 172644017 | 172644017 | 5:172644017:C:T | ATP6V0E1 | Left Ventricle |
| Wide-QRS | chr8 | 11787152 | 11787152 | 8:11787152:A:G | C8orf49;NEIL2 | Aorta |
| Wide-QRS | chr8 | 11808081 | 11808081 | 8:11808081:C:T | C8orf49;NEIL2 | Aorta |
| Wide-QRS | chr3 | 38603495 | 38603495 | 3:38603495:G:GGGGCACACAGAGT | SCN10A | Aorta |

| | | | | | | |
|---|---|---|---|---|---|---|
| Wide-QRS | chr3 | 38684397 | 38684397 | 3:38684397:A:T | SCN10A | Left Ventricle |
| Wide-QRS | chr18 | 42431244 | 42431244 | 18:42431244:A:G | RIT2 | Aorta |
| Wide-QRS | chr18 | 42431244 | 42431244 | 18:42431244:A:G | SETBP1 | Aorta |
| Wide-QRS | chr18 | 42431244 | 42431244 | 18:42431244:A:G | SETBP1 | Right Ventricle |
| Wide-QRS | chr18 | 42434615 | 42434615 | 18:42434615:A:G | RIT2 | Aorta |
| Wide-QRS | chr18 | 42434615 | 42434615 | 18:42434615:A:G | SETBP1 | Aorta |
| Wide-QRS | chr18 | 42434615 | 42434615 | 18:42434615:A:G | SETBP1 | Right Ventricle |
| Wide-QRS | chr16 | 58571189 | 58571189 | 16:58571189:C:T | GOT2 | Aorta |
| Wide-QRS | chr16 | 58571189 | 58571189 | 16:58571189:C:T | PRSS54;GINS3 | Left Ventricle |
| Wide-QRS | chr16 | 58573901 | 58573901 | 16:58573901:A:G | GOT2 | Aorta |
| Wide-QRS | chr16 | 58573901 | 58573901 | 16:58573901:A:G | PRSS54;GINS3 | Left Ventricle |
| Wide-QRS | chr16 | 58574253 | 58574253 | 16:58574253:C:T | GOT2 | Aorta |
| Wide-QRS | chr16 | 58574253 | 58574253 | 16:58574253:C:T | PRSS54;GINS3 | Left Ventricle |
| Wide-QRS | chr16 | 58577138 | 58577138 | 16:58577138:A:C | GOT2 | Aorta |
| Wide-QRS | chr16 | 58577138 | 58577138 | 16:58577138:A:C | PRSS54;GINS3 | Left Ventricle |
| Wide-QRS | chr16 | 58630414 | 58630414 | 16:58630414:A:G | SETD6 | Left Ventricle |
| Wide-QRS | chr16 | 58633881 | 58633881 | 16:58633881:C:T | SETD6 | Left Ventricle |
| Wide-QRS | chr16 | 58634751 | 58634751 | 16:58634751:A:C | SETD6 | Left Ventricle |
| Wide-QRS | chr16 | 58635162 | 58635162 | 16:58635162:C:T | SETD6 | Left Ventricle |
| Wide-QRS | chr16 | 58635233 | 58635233 | 16:58635233:C:G | SETD6 | Left Ventricle |
| Wide-QRS | chr16 | 58636871 | 58636871 | 16:58636871:A:G | SETD6 | Left Ventricle |
| Wide-QRS | chr16 | 58637528 | 58637528 | 16:58637528:C:G | SETD6 | Left Ventricle |
| Wide-QRS | chr13 | 74520186 | 74520186 | 13:74520186:A:T | KLF12 | Aorta |
| Wide-QRS | chr5 | 172644017 | 172644017 | 5:172644017:C:T | ATP6V0E1 | Aorta |
| Wide-QRS | chr5 | 172644017 | 172644017 | 5:172644017:C:T | ATP6V0E1 | Left Ventricle |

GWAS, genome wide association analyses. SNV, single-nucleotide variant. Chr, chromosome.

**Supplementary Table 16. Candidate genes**

| Phenotype | Lead SNV | Locus | start | end | source | Chr | BP (Hg38) | Reference Allele | Effect Allele | MAF | Beta | SE | P-Value | Nearest gene | PoPS gene | VEP | eQTL v10 | Hi-C | Final Candidate gene |
|---|---|---|---|---|---|---|---|---|---|---|---|---|---|---|---|---|---|---|---|
| Deep S-wave | chr6:36679512:A:G | 11 | 36179512 | 37179512 | LV | 6 | 36679512 | G | A | 0.198 | 0.067 | 0.008 | 6.48E-18 | *PANDAR; CDKN1A; DINOL; RAB44* | *PI16* | - | - | - | *PI16; CDKN1A* |
| Deep S-wave | chr18:22079043:A:G | 22 | 20882195 | 24094996 | LV | 18 | 22079043 | A | G | 0.249 | -0.039 | 0.007 | 4.07E-08 | *LINC01900; LOC124904259* | *GATA6* | - | - | *RBBP8* | *GATA6* |
| Ventricular heterogeneity | chr2:178857204:A:T | 6 | 176810900 | 180205849 | LV | 2 | 178857204 | A | T | 0.057 | -0.097 | 0.013 | 5.04E-13 | *LOC105373766; CCDC141; TTN* | *TTN* | - | - | - | *TTN* |
| Deep S-wave | chr1:3345694:C:T | 1 | 2845694 | 3845694 | LV | 1 | 3345694 | C | T | 0.099 | -0.073 | 0.011 | 5.83E-12 | *PRDM16* | *PRDM16* | - | - | - | *PRDM16* |
| Deep S-wave | chr2:40533143:C:T | 2 | 40353318 | 42429038 | LV | 2 | 40533143 | C | T | 0.042 | -0.096 | 0.015 | 6.16E-10 | *SLC8A1* | *SLC8A1* | - | - | *PKDCC* | *SLC8A1* |
| Deep S-wave | chr2:41929038:C:T | 2 | 40353318 | 42429038 | sec | 2 | 41929038 | T | C | 0.609 | 0.037 | 0.006 | 4.86E-09 | *LINC01914; LINC01913; LINC02898* | *COX7A2L* | - | *LINC01914* | - | *COX7A2L* |
| Deep S-wave | chr2:54666906:C:T | 3 | 54166906 | 55166906 | LV | 2 | 54666906 | T | C | 0.725 | -0.050 | 0.007 | 6.55E-13 | *SPTBN1* | *SPTBN1* | - | - | *C2orf73; SPTBN1* | *SPTBN1* |
| Deep S-wave | chr2:105488399:C:T | 4 | 104988399 | 105988399 | LV | 2 | 105488399 | T | C | 0.337 | -0.037 | 0.007 | 1.77E-08 | *FHL2* | *NCK2* | - | ***FHL2*** | *FHL2* | *FHL2* |
| Deep S-wave | chr2:178740015:A:G | 5 | 178272964 | 179388220 | LV | 2 | 178740015 | G | A | 0.046 | 0.111 | 0.015 | 4.82E-14 | *TTN* | *TTN* | *TTN* | - | - | *TTN* |
| Deep S-wave | chr3:38605556:C:T | 6 | 38242538 | 39242538 | sec | 3 | 38605556 | C | T | 0.187 | -0.050 | 0.008 | 6.22E-10 | *SCN5A* | *SCN5A* | - | - | *RPSA; SCN10A* | *SCN10A; SCN5A* |
| Deep S-wave | chr3:38742538:C:T | 6 | 38242538 | 39242538 | LV | 3 | 38742538 | T | C | 0.587 | -0.047 | 0.006 | 1.26E-13 | *SCN10A* | *SCN5A* | *SCN10A* | - | - | *SCN5A; SCN10A* |
| Deep S-wave | chr3:53248974:C:T | 7 | 52748974 | 53748974 | LV | 3 | 53248974 | T | C | 0.123 | -0.075 | 0.009 | 1.01E-15 | *TKT* | *TKT* | - | - | - | *TKT* |
| Deep S-wave | chr3:184723075:C:T | 8 | 184223075 | 185223075 | LV | 3 | 184723075 | T | C | 0.517 | 0.035 | 0.006 | 2.39E-08 | *LINC02069; LOC107986163; MAGEF1* | *EPHB3* | - | - | - | *EPHB3* |
| Deep S-wave | chr5:173216465:G:GC | 9 | 172929097 | 174153410 | LV | 5 | 173216465 | GC | G | 0.161 | 0.054 | 0.008 | 1.73E-10 | *NKX2-5* | *NKX2-5* | - | *NKX2-5* | *ATP6V0E1* | *NKX2-5* |
| Deep S-wave | chr6:7520632:A:AACT | 10 | 7020632 | 8020632 | LV | 6 | 7520632 | A | AACT | 0.163 | 0.049 | 0.008 | 7.46E-09 | *DSP-AS1* | *BMP6* | - | - | - | *BMP6* |
| Deep S-wave | chr7:46597651:C:T | 12 | 46097651 | 47097651 | LV | 7 | 46597651 | T | C | 0.574 | -0.039 | 0.006 | 9.25E-10 | *LOC730338* | - | - | - | - | *LOC730338* |
| Deep S-wave | chr8:8684610:C:T | 13 | 8180708 | 10730430 | LV | 8 | 8684610 | T | C | 0.397 | -0.042 | 0.006 | 3.02E-11 | *LOC124901881* | *MFHAS1* | - | - | - | *MFHAS1* |
| Deep S-wave | chr8:105648431:C:T | 14 | 105148431 | 106148431 | LV | 8 | 105648431 | T | C | 0.136 | -0.050 | 0.009 | 3.73E-08 | *ZFPM2* | *ZFPM2* | - | - | - | *ZFPM2* |
| Deep S-wave | chr10:33345034:C:T | 15 | 32845034 | 33845034 | LV | 10 | 33345034 | C | T | 0.092 | -0.111 | 0.011 | 8.78E-25 | *NRP1* | *NRP1* | - | - | - | *NRP1* |
| Deep S-wave | chr10:52464217:A:G | 16 | 51964217 | 52964217 | LV | 10 | 52464217 | A | G | 0.759 | -0.050 | 0.007 | 3.17E-12 | *LNCAROD* | *DKK1* | - | - | - | *DKK1* |
| Deep S-wave | chr10:90927368:C:G | 17 | 90427368 | 91427368 | LV | 10 | 90927368 | C | G | 0.552 | 0.035 | 0.006 | 2.14E-08 | *ANKRD1* | *ANKRD1* | - | - | - | *ANKRD1* |
| Deep S-wave | chr10:110816937:C:T | 18 | 110316937 | 111316937 | LV | 10 | 110816937 | T | C | 0.864 | 0.052 | 0.009 | 8.14E-09 | *RBM20* | *PDCD4* | - | - | - | *PDCD4; RBM20* |
| Deep S-wave | chr11:2463573:C:T | 19 | 1963573 | 2963573 | LV | 11 | 2463573 | T | C | 0.912 | -0.067 | 0.011 | 1.26E-09 | *TRPM5* | *KCNQ1* | - | - | - | *KCNQ1* |
| Deep S-wave | chr12:114924125:A:G | 20 | 114424125 | 115424125 | LV | 12 | 114924125 | A | G | 0.729 | -0.100 | 0.007 | 1.97E-45 | *TBX3-AS1* | *TBX3* | - | - | - | *TBX3* |
| Deep S-wave | chr13:50243690:C:T | 21 | 49743690 | 50743690 | LV | 13 | 50243690 | C | T | 0.376 | 0.039 | 0.006 | 1.48E-09 | *DLEU1; LOC124900337* | *DLEU1* | - | - | - | *DLEU1* |
| Deep S-wave | chr18:35090057:C:T | 23 | 34590057 | 35590057 | LV | 18 | 35090057 | T | C | 0.689 | 0.037 | 0.007 | 4.46E-08 | *MAPRE2* | *ZNF24* | - | *MAPRE2* | *MAPRE2; ZNF397* | *ZNF24; MAPRE2* |
| Deep S-wave | chr20:35206575:A:G | 24 | 33847029 | 36694375 | LV | 20 | 35206575 | G | A | 0.268 | -0.040 | 0.007 | 1.35E-08 | *PROCR; MMP24; MMP24-AS1-EDEM2* | *TRPC4AP* | - | - | *RBM39; TRPC4AP* | *TRPC4AP* |
| Ventricular heterogeneity | chr1:6212077:A:G | 1 | 5712077 | 6712077 | LV | 1 | 6212077 | A | G | 0.317 | 0.055 | 0.007 | 3.49E-16 | [illegible]*7-AS1; ICMT-DT; ICMT; CHD5; GPR153; RNF207; HES3;* [illegible] | *GPR153* | - | - | - | *GPR153* |
| Ventricular heterogeneity | chr1:40785289:C:T | 2 | 40285289 | 41285289 | LV | 1 | 40785289 | C | T | 0.022 | -0.185 | 0.021 | 8.19E-19 | *MIR30C1; MIR30E; NFYC; KCNQ4* | *CITED4* | - | - | - | *CITED4* |
| Ventricular heterogeneity | chr1:54276945:A:G | 3 | 53776945 | 54776945 | LV | 1 | 54276945 | A | G | 0.563 | -0.047 | 0.006 | 8.33E-14 | *SSBP3* | *SSBP3* | - | ***SSBP3*** | - | *SSBP3* |
| Ventricular heterogeneity | chr1:61429917:A:C | 4 | 60929917 | 61929917 | LV | 1 | 61429917 | C | A | 0.504 | -0.044 | 0.006 | 1.94E-12 | *NFIA* | *NFIA* | - | - | - | *NFIA* |
| Ventricular heterogeneity | chr1:168718274:C:T | 5 | 168218274 | 169218274 | LV | 1 | 168718274 | T | C | 0.266 | 0.050 | 0.007 | 1.28E-12 | *DPT* | *DPT* | - | - | - | *DPT* |
| Ventricular heterogeneity | chr3:38645878:C:T | 7 | 38145878 | 39145878 | LV | 3 | 38645878 | T | C | 0.977 | -0.307 | 0.023 | 1.80E-40 | *SCN5A* | *SCN5A* | - | - | - | *SCN5A* |
| Ventricular heterogeneity | chr8:105335669:A:T | 8 | 104835669 | 105835669 | LV | 8 | 105335669 | T | A | 0.038 | 0.103 | 0.016 | 1.84E-10 | *ZFPM2* | *ZFPM2* | - | - | - | *ZFPM2* |
| Ventricular heterogeneity | chr11:2463573:C:T | 9 | 1963573 | 2963573 | LV | 11 | 2463573 | T | C | 0.912 | 0.078 | 0.011 | 1.02E-12 | *TRPM5* | *KCNQ1* | - | - | - | *KCNQ1* |
| Ventricular heterogeneity | chr11:65592439:C:T | 10 | 65092439 | 66092439 | LV | 11 | 65592439 | C | T | 0.735 | 0.043 | 0.007 | 1.57E-09 | *ZNRD2; FAM89B; ZNRD2-DT; EHBP1L1; PCNX3; LTBP3* | *RELA* | - | - | - | *RELA* |
| Ventricular heterogeneity | chr12:24446644:A:G | 11 | 23946644 | 24946644 | LV | 12 | 24446644 | A | G | 0.489 | -0.054 | 0.006 | 4.72E-18 | *SOX5* | *SOX5* | - | ***SOX5*** | - | *SOX5* |
| Ventricular heterogeneity | chr13:73944073:A:G | 12 | 73444073 | 74444073 | LV | 13 | 73944073 | G | A | 0.367 | 0.049 | 0.006 | 3.34E-14 | *KLF12* | *KLF12* | - | ***KLF12*** | *KLF12* | *KLF12* |
| Ventricular heterogeneity | chr14:23439686:C:G | 13 | 22939686 | 23939686 | LV | 14 | 23439686 | G | C | 0.014 | 0.148 | 0.027 | 2.99E-08 | *MIR208B; NGDN; MYH6; MYH7* | *PABPN1* | - | - | *SLC22A17* | *SLC22A17; MYH6; PABN1* |
| Ventricular heterogeneity | chr16:959667:A:G | 14 | 459667 | 1459667 | LV | 16 | 959667 | A | G | 0.375 | 0.037 | 0.006 | 8.05E-09 | *LMF1-AS1; CEROX1; LOC124903620; SOX8; LMF1* | *SOX8* | - | *LMF1* | [illegible]*; SOX8; LMF1; CAPN15; SSTR*[illegible] | *SOX8; LMF1* |
| Ventricular heterogeneity | chr16:11597897:C:T | 15 | 11097897 | 12097897 | LV | 16 | 11597897 | T | C | 0.486 | -0.056 | 0.006 | 2.90E-19 | *LITAF* | *LITAF* | - | - | *LITAF* | *LITAF* |
| Prominent T-wave | chr1:6219310:C:G | 1 | 5719310 | 6719310 | LV | 1 | 6219310 | G | C | 0.273 | -0.053 | 0.007 | 2.56E-14 | *RNF207* | *ESPN* | *RNF207* | - | - | *RNF207* |
| Prominent T-wave | chr1:9441433:A:G | 2 | 8941433 | 9941433 | LV | 1 | 9441433 | G | A | 0.079 | -0.067 | 0.012 | 6.98E-09 | *LINC02606* | *CA6* | - | - | - | *CA6* |
| Prominent T-wave | chr1:54270301:C:T | 3 | 53770301 | 54770301 | LV | 1 | 54270301 | C | T | 0.560 | 0.051 | 0.006 | 7.81E-16 | *SSBP3* | *SSBP3* | - | - | - | *SSBP3* |
| Prominent T-wave | chr1:61429585:A:C | 4 | 60929585 | 61929585 | LV | 1 | 61429585 | C | A | 0.504 | 0.051 | 0.006 | 2.36E-16 | *NFIA* | *NFIA* | - | - | *NFIA* | *NFIA* |
| Prominent T-wave | chr1:111920327:T:TCC | 5 | 111420327 | 112420327 | LV | 1 | 111920327 | TCC | T | 0.267 | -0.040 | 0.007 | 1.33E-08 | *KCND3* | *FAM212B* | - | ***KCND3*** | - | *KCND3* |
| Prominent T-wave | chr1:112017615:A:G | 5 | 111420327 | 112420327 | sec | 1 | 112017615 | G | A | 0.015 | -0.145 | 0.026 | 2.33E-08 | *KCND3; LINC01750* | *FAM212B* | - | ***KCND3*** | - | *KCND3* |
| Prominent T-wave | chr1:156436589:C:G | 6 | 154410401 | 158443146 | LV | 1 | 156436589 | G | C | 0.599 | -0.039 | 0.006 | 1.47E-09 | *MIR9-1HG; MIR9-1* | *LMNA* | - | - | *RHBG;CCT3* | *LMNA* |
| Prominent T-wave | chr1:228763381:A:G | 7 | 228263381 | 229263381 | LV | 1 | 228763381 | A | G | 0.558 | 0.036 | 0.006 | 7.67E-09 | *RNA5S15* | *RHOU* | - | - | - | *RHOU* |
| Prominent T-wave | chr2:36425673:G:T | 8 | 35925673 | 36925673 | LV | 2 | 36425673 | T | G | 0.429 | -0.039 | 0.006 | 3.34E-10 | *LOC124907753* | *CRIM1* | - | - | - | *CRIM1* |
| Prominent T-wave | chr2:178740015:A:G | 9 | 178272964 | 179388220 | LV | 2 | 178740015 | G | A | 0.046 | -0.114 | 0.015 | 4.93E-15 | *TTN* | *TTN* | *TTN* | - | - | *TTN* |
| Prominent T-wave | chr2:212498079:A:AAAC | 10 | 211998079 | 212998079 | LV | 2 | 212498079 | AAAC | A | 0.265 | -0.040 | 0.007 | 1.23E-08 | *ERBB4* | *ERBB4* | - | - | - | *ERBB4* |
| Prominent T-wave | chr3:38596503:C:T | 11 | 38096503 | 39096503 | LV | 3 | 38596503 | T | C | 0.976 | 0.150 | 0.023 | 3.61E-11 | *SCN5A* | *SCN5A* | - | - | - | *SCN5A* |
| Prominent T-wave | chr3:38618461:C:T | 11 | 38096503 | 39096503 | sec | 3 | 38618461 | C | T | 0.332 | -0.043 | 0.007 | 7.36E-11 | *SCN5A* | *SCN5A* | - | - | - | *SCN5A* |
| Prominent T-wave | chr4:23819105:A:G | 12 | 23319105 | 24319105 | LV | 4 | 23819105 | A | G | 0.247 | -0.047 | 0.007 | 5.83E-11 | *PPARGC1A* | *PPARGC1A* | - | - | - | *PPARGC1A* |
| Prominent T-wave | chr4:110680831:A:G | 13 | 110180831 | 111180831 | LV | 4 | 110680831 | G | A | 0.697 | -0.041 | 0.007 | 2.21E-09 | *PITX2* | *PITX2* | - | - | - | *PITX2* |
| Prominent T-wave | chr5:108884853:C:T | 14 | 108384853 | 109384853 | LV | 5 | 108884853 | T | C | 0.083 | -0.065 | 0.011 | 9.43E-09 | *FER* | *FER* | - | - | *FBXL17* | *FER* |
| Prominent T-wave | chr5:173217014:C:T | 15 | 172929097 | 174254791 | LV | 5 | 173217014 | C | T | 0.139 | -0.072 | 0.009 | 2.66E-15 | *NKX2-5* | *NKX2-5* | - | - | *ATP6V0E1* | *NKX2-5* |
| Prominent T-wave | chr6:36679512:A:G | 16 | 36179512 | 37179512 | LV | 6 | 36679512 | G | A | 0.198 | -0.063 | 0.008 | 5.48E-16 | *PANDAR; CDKN1A; DINOL; RAB44* | *PIM1* | - | - | - | *PIM1; CDKN1A* |
| Prominent T-wave | chr6:118333857:C:T | 17 | 117833857 | 118833857 | LV | 6 | 118333857 | T | C | 0.478 | -0.042 | 0.006 | 1.72E-11 | *SLC35F1* | *PLN* | - | *RPL29P3* | - | *PLN; SLC35F1* |
| Prominent T-wave | chr7:35410168:A:C | 18 | 34910168 | 35910168 | LV | 7 | 35410168 | A | C | 0.256 | 0.039 | 0.007 | 2.62E-08 | *LOC401324* | *TBX20* | - | - | - | *TBX20* |
| Prominent T-wave | chr7:116546187:A:G | 19 | 116046187 | 117046187 | LV | 7 | 116546187 | A | G | 0.591 | 0.036 | 0.006 | 7.12E-09 | *CAV1* | *CAV1* | - | - | *CAV1* | *CAV1* |
| Prominent T-wave | chr8:70176782:C:T | 20 | 69676782 | 70676782 | LV | 8 | 70176782 | T | C | 0.897 | 0.060 | 0.010 | 3.66E-09 | *NCOA2* | *NCOA2* | - | - | *NCOA2;RP11-382J12.1;TRAM1* | *NCOA2; TRAM1* |
| Prominent T-wave | chr10:33348012:A:G | 21 | 32865363 | 33865363 | sec | 10 | 33348012 | A | G | 0.877 | 0.065 | 0.010 | 6.15E-11 | *NRP1* | *NRP1* | - | - | - | *NRP1* |
| Prominent T-wave | chr10:33365363:A:G | 21 | 32865363 | 33865363 | LV | 10 | 33365363 | G | A | 0.093 | 0.081 | 0.011 | 1.01E-13 | *NRP1* | *NRP1* | - | - | - | *NRP1* |
| Prominent T-wave | chr10:52452837:C:T | 22 | 51952837 | 52952837 | LV | 10 | 52452837 | T | C | 0.758 | 0.052 | 0.007 | 4.37E-13 | *LNCAROD* | *DKK1* | - | - | - | *DKK1* |
| Prominent T-wave | chr10:63629449:C:G | 23 | 63129449 | 64129449 | LV | 10 | 63629449 | G | C | 0.279 | -0.038 | 0.007 | 3.21E-08 | *LOC101929846; LOC124902438; REEP3* | *JMJD1C* | - | - | *JMJD1C* | *JMJD1C* |
| Prominent T-wave | chr11:47324827:A:G | 24 | 46256027 | 49282797 | LV | 11 | 47324827 | G | A | 0.111 | 0.065 | 0.010 | 3.35E-11 | *SLC39A13-AS1; MYBPC3; SPI1; MADD* | *MYBPC3* | *MADD* | - | [illegible]*DD;MYBPC3; NR1H3;ACP2; D*[illegible] | *MYBPC3; NR1H3* |
| Prominent T-wave | chr11:47353377:C:G | 24 | 46256027 | 49282797 | sec | 11 | 47353377 | C | G | 0.138 | -0.058 | 0.009 | 1.06E-10 | *MYBPC3* | *MYBPC3* | *MADD* | - | - | *MYBPC3* |
| Prominent T-wave | chr12:65558128:C:T | 25 | 65058128 | 66058128 | LV | 12 | 65558128 | T | C | 0.829 | -0.054 | 0.008 | 2.10E-10 | *MSRB3-AS1; LOC105369187; LINC02454; LOC10536980*[illegible] | *MSRB3* | - | - | *HMGA2* | *MSRB3* |
| Prominent T-wave | chr12:114928864:A:T | 26 | 114428864 | 115428864 | LV | 12 | 114928864 | A | T | 0.723 | 0.070 | 0.007 | 1.09E-23 | *TBX3-AS1* | *TBX3* | - | - | - | *TBX3* |
| Prominent T-wave | chr13:50199654:C:T | 27 | 49699654 | 50699654 | LV | 13 | 50199654 | C | T | 0.477 | -0.047 | 0.006 | 5.18E-14 | *DLEU1* | *DLEU1* | - | - | *RNASEH2B* | *DLEU1; RNASEH2B* |
| Prominent T-wave | chr15:57962547:C:T | 28 | 57462547 | 58462547 | LV | 15 | 57962547 | T | C | 0.529 | 0.038 | 0.006 | 9.85E-10 | *ALDH1A2* | *ALDH1A2* | *ALDH1A2* | - | - | *ALDH1A2* |
| Prominent T-wave | chr16:11587842:A:G | 29 | 11087842 | 12087842 | LV | 16 | 11587842 | A | G | 0.307 | 0.040 | 0.007 | 1.65E-09 | *LITAF* | *LITAF* | - | - | *LITAF* | *LITAF* |
| Prominent T-wave | chr16:58424541:C:T | 30 | 57924541 | 58924541 | LV | 16 | 58424541 | T | C | 0.700 | 0.050 | 0.007 | 1.24E-13 | *LINC02137; GINS3; NDRG4* | *CNOT1* | - | - | *NDRG4* | *NDRG4; CNOT1* |
| Prominent T-wave | chr17:12643031:C:T | 31 | 12143031 | 13143031 | LV | 17 | 12643031 | T | C | 0.460 | -0.043 | 0.006 | 6.69E-12 | *MYOCD-AS1; LOC105371540; LINC00670; MYOCD* | *MYOCD* | - | - | - | *MYOCD* |
| Prominent T-wave | chr17:18160127:C:T | 32 | 16371475 | 19400300 | LV | 17 | 18160127 | T | C | 0.607 | 0.035 | 0.006 | 4.43E-08 | *MYO15A; ALKBH5* | *TOM1L2* | - | - | *ALKBH5* | *ALKBH5; TOM1L2* |
| Prominent T-wave | chr18:35092872:A:G | 33 | 34592872 | 35592872 | LV | 18 | 35092872 | G | A | 0.688 | -0.039 | 0.007 | 4.38E-09 | *MAPRE2* | *MAPRE2* | - | *MAPRE2* | *MAPRE2;ZNF397* | *MAPRE2* |
| Prominent T-wave | chr18:44869650:A:G | 34 | 44369650 | 45369650 | LV | 18 | 44869650 | A | G | 0.449 | -0.037 | 0.006 | 2.04E-09 | *SETBP1* | *SETBP1* | - | - | *RIT2; SETBP1; RIT2* | *SETBP1* |
| Prominent T-wave | chr19:46346189:A:G | 35 | 45846189 | 46846189 | LV | 19 | 46346189 | A | G | 0.308 | 0.040 | 0.007 | 3.15E-09 | *PPP5C* | *PPP5C* | - | ***PPP5C;*** *SYMPK-AS1* | *PPP5C;AP2S1* | *PPP5C; AP2S1; SYMPK* |
| Wide-QRS | chr2:36875106:A:G | 1 | 36375106 | 37375106 | LV | 2 | 36875106 | A | G | 0.441 | 0.035 | 0.006 | 2.73E-08 | *STRN* | *STRN* | - | - | - | *STRN* |
| Wide-QRS | chr2:178975161:A:G | 2 | 178475161 | 179475161 | LV | 2 | 178975161 | G | A | 0.037 | 0.105 | 0.016 | 1.06E-10 | *CCDC141* | *TTN* | *CCDC141* | - | - | *CCDC141* |
| Wide-QRS | chr3:38562004:G:GGGGCACACAGAGT | 3 | 38233833 | 39233833 | sec | 3 | 38562004 | GGGGCACACAGAGT | G | 0.178 | 0.040 | 0.008 | 7.74E-07 | *SCN5A* | *SCN5A* | - | - | *SCN10A* | *SCN10A* |
| Wide-QRS | chr3:38642906:A:T | 3 | 38233833 | 39233833 | sec | 3 | 38642906 | A | T | 0.977 | 0.129 | 0.023 | 2.12E-08 | *SCN5A* | *SCN5A* | - | - | *SCN10A* | *SCN5A* |
| Wide-QRS | chr3:38733833:C:G | 3 | 38233833 | 39233833 | LV | 3 | 38733833 | C | G | 0.502 | -0.035 | 0.006 | 1.57E-08 | *SCN10A* | *SCN5A* | - | - | *SCN10A* | *SCN5A* |
| Wide-QRS | chr3:149578632:A:C | 4 | 149078632 | 150078632 | LV | 3 | 149578632 | A | C | 0.077 | 0.066 | 0.012 | 1.36E-08 | *WWTR1* | *WWTR1* | - | - | - | *WWTR1* |
| Wide-QRS | chr3:172056811:C:G | 5 | 171556811 | 172556811 | LV | 3 | 172056811 | G | C | 0.400 | 0.042 | 0.006 | 6.57E-11 | *FNDC3B* | *FNDC3B* | - | - | - | *FNDC3B* |
| Wide-QRS | chr4:113507558:C:T | 6 | 113007558 | 114007558 | LV | 4 | 113507558 | C | T | 0.255 | -0.039 | 0.007 | 4.95E-08 | *CAMK2D* | *CAMK2D* | - | - | - | *CAMK2D* |
| Wide-QRS | chr5:173047352:C:T | 7 | 172929097 | 174254791 | sec | 5 | 173047352 | C | T | 0.533 | -0.032 | 0.006 | 3.13E-07 | *CREBRF; SNORA74B; ATP6V0E1* | *NKX2-5* | - | - | - | *NKX2-5* |
| Wide-QRS | chr5:173217014:C:T | 7 | 172929097 | 174254791 | LV | 5 | 173217014 | C | T | 0.139 | 0.053 | 0.009 | 4.74E-09 | *NKX2-5* | *NKX2-5* | - | - | *ATP6V0E1* | *NKX2-5* |
| Wide-QRS | chr6:36679512:A:G | 8 | 36179512 | 37179512 | LV | 6 | 36679512 | G | A | 0.198 | 0.066 | 0.008 | 2.20E-17 | *PANDAR; CDKN1A; DINOL; RAB44* | *PIM1* | - | - | - | *PIM1; CDKN1A* |
| Wide-QRS | chr7:46595000:C:G | 9 | 46095000 | 47095000 | LV | 7 | 46595000 | C | G | 0.556 | -0.038 | 0.006 | 2.04E-09 | *LOC730338* | - | - | - | - | *LOC730338* |
| Wide-QRS | chr8:11922131:A:G | 10 | 8347157 | 12087843 | LV | 8 | 11922131 | A | G | 0.289 | -0.048 | 0.007 | 2.13E-12 | *1122STRN7* | *GATA4* | - | - | *C8orf49;NEIL2* | *GATA4* |
| Wide-QRS | chr10:90933846:C:T | 11 | 90433846 | 91433846 | LV | 10 | 90933846 | T | C | 0.313 | 0.038 | 0.007 | 1.14E-08 | *ANKRD1* | *ANKRD1* | - | - | - | *ANKRD1* |
| Wide-QRS | chr12:24507028:A:G | 12 | 22459145 | 25636225 | LV | 12 | 24507028 | G | A | 0.541 | 0.052 | 0.006 | 1.62E-16 | *SOX5* | *C12orf77* | - | - | - | *C12orf77* |
| Wide-QRS | chr13:73935209:A:G | 13 | 73435209 | 74435209 | LV | 13 | 73935209 | G | A | 0.367 | -0.060 | 0.006 | 3.44E-20 | *KLF12* | *KLF12* | - | ***KLF12*** | *KLF12* | *KLF12* |
| Wide-QRS | chr14:23042832:A:G | 14 | 22935779 | 23935779 | sec | 14 | 23042832 | G | A | 0.013 | -0.142 | 0.027 | 1.25E-07 | *PSMB11* | *MYH6* | *PSMB11* | - | - | *PSMB11; MYH6* |
| Wide-QRS | chr14:23435779:C:T | 14 | 22935779 | 23935779 | LV | 14 | 23435779 | C | T | 0.013 | -0.155 | 0.027 | 1.01E-08 | *10012SCN10A; NGDN; MIR208A; MYH6; MYH7* | *MYH6* | *PSMB11* | - | - | *MYH6* |
| Wide-QRS | chr16:58551465:A:C | 15 | 58051465 | 59051465 | LV | 16 | 58551465 | C | A | 0.680 | -0.038 | 0.007 | 2.20E-08 | *CNOT1* | *NDRG4* | - | - | *GOT2; PRSS54;GINS3; SETD6* | *NDRG4* |
| Wide-QRS | chr17:55310516:A:T | 16 | 54810516 | 55810516 | LV | 17 | 55310516 | T | A | 0.329 | -0.037 | 0.007 | 1.69E-08 | *HLF* | *HLF* | - | - | - | *HLF* |
| Wide-QRS | chr18:44859921:C:T | 17 | 44359921 | 45359921 | LV | 18 | 44859921 | C | T | 0.407 | 0.051 | 0.006 | 5.22E-16 | *SETBP1* | *SETBP1* | - | - | *SETBP1; RIT2* | *SETBP1* |

GWAS, genome wide association analyses. SNV, single-nucleotide variant. LV, lead variant. Sec, secondary conditionally independent variant. Chr, chromosome. BP, base position. MAF, minor allele frequency. SE, standard error. PoPS, polygenic priority scores. Genome wide significant variants were defined by P <5 × 10−8.

**Supplementary Table 17. GSEA results for lead and secondary variants**

| Phenotype score | ID | Description | Gene Ratio | Rich Factor | Fold Enrichment | zScore | P-Value | Adjusted P-Value | Q-value | Count |
|---|---|---|---|---|---|---|---|---|---|---|
| Deep S-wave | GO:0048738 | cardiac muscle tissue development | 11/26 | 0.04 | 31.88 | 18.27 | 1.17E-14 | **1.52E-11** | 7.62E-12 | 11 |
| Deep S-wave | GO:0003007 | heart morphogenesis | 11/26 | 0.04 | 29.32 | 17.48 | 2.95E-14 | **1.91E-11** | 9.59E-12 | 11 |
| Deep S-wave | GO:0035051 | cardiocyte differentiation | 9/26 | 0.05 | 39.35 | 18.43 | 6.97E-13 | **3.01E-10** | 1.51E-10 | 9 |
| Deep S-wave | GO:0014706 | striated muscle tissue development | 11/26 | 0.03 | 18.94 | 13.84 | 3.46E-12 | **1.12E-09** | 5.62E-10 | 11 |
| Deep S-wave | GO:0055007 | cardiac muscle cell differentiation | 8/26 | 0.06 | 44.59 | 18.54 | 5.82E-12 | **1.32E-09** | 6.63E-10 | 8 |
| Deep S-wave | GO:0060537 | muscle tissue development | 11/26 | 0.02 | 17.97 | 13.45 | 6.13E-12 | **1.32E-09** | 6.63E-10 | 11 |
| Deep S-wave | GO:0055006 | cardiac cell development | 7/26 | 0.07 | 53.81 | 19.11 | 3.82E-11 | **7.07E-09** | 3.54E-09 | 7 |
| Deep S-wave | GO:0042692 | muscle cell differentiation | 10/26 | 0.02 | 16.90 | 12.38 | 1.29E-10 | **2.08E-08** | 1.04E-08 | 10 |
| Deep S-wave | GO:0051146 | striated muscle cell differentiation | 9/26 | 0.03 | 20.93 | 13.19 | 2.02E-10 | **2.90E-08** | 1.45E-08 | 9 |
| Deep S-wave | GO:0055013 | cardiac muscle cell development | 6/26 | 0.07 | 49.79 | 16.99 | 1.78E-09 | **2.31E-07** | 1.16E-07 | 6 |
| Deep S-wave | GO:0003205 | cardiac chamber development | 7/26 | 0.04 | 29.72 | 14.01 | 2.52E-09 | **2.97E-07** | 1.49E-07 | 7 |
| Deep S-wave | GO:0055002 | striated muscle cell development | 7/26 | 0.04 | 28.88 | 13.80 | 3.08E-09 | **3.32E-07** | 1.67E-07 | 7 |
| Deep S-wave | GO:0003012 | muscle system process | 9/26 | 0.02 | 14.13 | 10.62 | 6.34E-09 | **6.32E-07** | 3.17E-07 | 9 |
| Deep S-wave | GO:0055001 | muscle cell development | 7/26 | 0.03 | 24.93 | 12.76 | 8.54E-09 | **7.90E-07** | 3.96E-07 | 7 |
| Deep S-wave | GO:0003206 | cardiac chamber morphogenesis | 6/26 | 0.05 | 33.96 | 13.91 | 1.80E-08 | **1.56E-06** | 7.80E-07 | 6 |
| Deep S-wave | GO:0060047 | heart contraction | 7/26 | 0.03 | 20.20 | 11.39 | 3.64E-08 | **2.91E-06** | 1.46E-06 | 7 |
| Deep S-wave | GO:0060048 | cardiac muscle contraction | 6/26 | 0.04 | 29.81 | 12.98 | 3.94E-08 | **2.91E-06** | 1.46E-06 | 6 |
| Deep S-wave | GO:0003148 | outflow tract septum morphogenesis | 4/26 | 0.15 | 112.34 | 21.04 | 4.05E-08 | **2.91E-06** | 1.46E-06 | 4 |
| Deep S-wave | GO:0003015 | heart process | 7/26 | 0.03 | 19.51 | 11.17 | 4.62E-08 | **3.14E-06** | 1.57E-06 | 7 |
| Deep S-wave | GO:0060411 | cardiac septum morphogenesis | 5/26 | 0.07 | 49.34 | 15.43 | 4.84E-08 | **3.14E-06** | 1.57E-06 | 5 |
| Deep S-wave | GO:0055117 | regulation of cardiac muscle contraction | 5/26 | 0.06 | 46.22 | 14.91 | 6.74E-08 | **4.16E-06** | 2.08E-06 | 5 |
| Deep S-wave | GO:0003151 | outflow tract morphogenesis | 5/26 | 0.06 | 44.53 | 14.63 | 8.14E-08 | **4.79E-06** | 2.40E-06 | 5 |
| Deep S-wave | GO:0003161 | cardiac conduction system development | 4/26 | 0.11 | 78.94 | 17.57 | 1.77E-07 | **9.97E-06** | 5.00E-06 | 4 |
| Deep S-wave | GO:0061337 | cardiac conduction | 5/26 | 0.05 | 37.64 | 13.40 | 1.90E-07 | **1.02E-05** | 5.13E-06 | 5 |
| Deep S-wave | GO:0006941 | striated muscle contraction | 6/26 | 0.03 | 22.58 | 11.19 | 2.05E-07 | **1.06E-05** | 5.31E-06 | 6 |
| Deep S-wave | GO:0006942 | regulation of striated muscle contraction | 5/26 | 0.05 | 36.15 | 13.12 | 2.32E-07 | **1.16E-05** | 5.80E-06 | 5 |
| Deep S-wave | GO:0003279 | cardiac septum development | 5/26 | 0.05 | 32.89 | 12.48 | 3.72E-07 | **1.79E-05** | 8.95E-06 | 5 |
| Deep S-wave | GO:0006936 | muscle contraction | 7/26 | 0.02 | 14.28 | 9.39 | 3.86E-07 | **1.79E-05** | 8.96E-06 | 7 |
| Deep S-wave | GO:0086065 | cell communication involved in cardiac conduction | 4/26 | 0.07 | 52.16 | 14.20 | 9.67E-07 | **4.29E-05** | 2.15E-05 | 4 |
| Deep S-wave | GO:0090257 | regulation of muscle system process | 6/26 | 0.02 | 17.25 | 9.65 | 9.94E-07 | **4.29E-05** | 2.15E-05 | 6 |
| Deep S-wave | GO:0055008 | cardiac muscle tissue morphogenesis | 4/26 | 0.07 | 48.68 | 13.70 | 1.28E-06 | **5.35E-05** | 2.68E-05 | 4 |
| Deep S-wave | GO:0055021 | regulation of cardiac muscle tissue growth | 4/26 | 0.06 | 42.95 | 12.83 | 2.12E-06 | **8.59E-05** | 4.30E-05 | 4 |
| Deep S-wave | GO:0051148 | negative regulation of muscle cell differentiation | 4/26 | 0.06 | 40.57 | 12.46 | 2.67E-06 | **1.05E-04** | 5.25E-05 | 4 |
| Deep S-wave | GO:0060415 | muscle tissue morphogenesis | 4/26 | 0.05 | 40.01 | 12.37 | 2.82E-06 | **1.07E-04** | 5.39E-05 | 4 |
| Deep S-wave | GO:0060420 | regulation of heart growth | 4/26 | 0.05 | 39.47 | 12.28 | 2.98E-06 | **1.10E-04** | 5.53E-05 | 4 |
| Deep S-wave | GO:0006937 | regulation of muscle contraction | 5/26 | 0.03 | 20.98 | 9.81 | 3.43E-06 | **1.21E-04** | 6.06E-05 | 5 |
| Deep S-wave | GO:0003228 | atrial cardiac muscle tissue development | 3/26 | 0.14 | 99.58 | 17.13 | 3.45E-06 | **1.21E-04** | 6.06E-05 | 3 |
| Deep S-wave | GO:0048644 | muscle organ morphogenesis | 4/26 | 0.05 | 36.06 | 11.71 | 4.28E-06 | **1.46E-04** | 7.31E-05 | 4 |
| Deep S-wave | GO:0035994 | response to muscle stretch | 3/26 | 0.12 | 87.63 | 16.05 | 5.14E-06 | **1.68E-04** | 8.42E-05 | 3 |
| Deep S-wave | GO:0086001 | cardiac muscle cell action potential | 4/26 | 0.05 | 34.36 | 11.42 | 5.19E-06 | **1.68E-04** | 8.42E-05 | 4 |
| Deep S-wave | GO:0060485 | mesenchyme development | 6/26 | 0.02 | 12.85 | 8.18 | 5.46E-06 | **1.73E-04** | 8.65E-05 | 6 |
| Deep S-wave | GO:0055017 | cardiac muscle tissue growth | 4/26 | 0.04 | 31.75 | 10.95 | 7.11E-06 | **2.19E-04** | 1.10E-04 | 4 |
| Deep S-wave | GO:0086010 | membrane depolarization during action potential | 3/26 | 0.10 | 73.02 | 14.62 | 9.03E-06 | **2.71E-04** | 1.36E-04 | 3 |
| Deep S-wave | GO:0008016 | regulation of heart contraction | 5/26 | 0.02 | 17.14 | 8.77 | 9.21E-06 | **2.71E-04** | 1.36E-04 | 5 |
| Deep S-wave | GO:0060419 | heart growth | 4/26 | 0.04 | 29.21 | 10.47 | 9.91E-06 | **2.81E-04** | 1.41E-04 | 4 |
| Deep S-wave | GO:0086019 | cell-cell signaling involved in cardiac conduction | 3/26 | 0.10 | 70.67 | 14.38 | 9.99E-06 | **2.81E-04** | 1.41E-04 | 3 |
| Deep S-wave | GO:0046620 | regulation of organ growth | 4/26 | 0.04 | 28.36 | 10.31 | 1.11E-05 | **3.04E-04** | 1.52E-04 | 4 |
| Deep S-wave | GO:0009612 | response to mechanical stimulus | 5/26 | 0.02 | 16.45 | 8.57 | 1.12E-05 | **3.04E-04** | 1.52E-04 | 5 |
| Deep S-wave | GO:0002027 | regulation of heart rate | 4/26 | 0.04 | 27.82 | 10.20 | 1.20E-05 | **3.18E-04** | 1.59E-04 | 4 |
| Deep S-wave | GO:0007178 | cell surface receptor protein serine/threonine kinase signaling pathway | 6/26 | 0.01 | 10.31 | 7.19 | 1.91E-05 | **4.96E-04** | 2.48E-04 | 6 |
| Deep S-wave | GO:0006814 | sodium ion transport | 5/26 | 0.02 | 14.55 | 8.00 | 2.03E-05 | **5.17E-04** | 2.59E-04 | 5 |
| Deep S-wave | GO:0051154 | negative regulation of striated muscle cell differentiation | 3/26 | 0.07 | 52.16 | 12.29 | 2.53E-05 | **6.30E-04** | 3.16E-04 | 3 |
| Deep S-wave | GO:0003231 | cardiac ventricle development | 4/26 | 0.03 | 22.82 | 9.17 | 2.63E-05 | **6.42E-04** | 3.22E-04 | 4 |
| Deep S-wave | GO:0060412 | ventricular septum morphogenesis | 3/26 | 0.07 | 50.95 | 12.14 | 2.71E-05 | **6.45E-04** | 3.23E-04 | 3 |
| Deep S-wave | GO:1903522 | regulation of blood circulation | 5/26 | 0.02 | 13.67 | 7.72 | 2.74E-05 | **6.45E-04** | 3.23E-04 | 5 |
| Deep S-wave | GO:0060043 | regulation of cardiac muscle cell proliferation | 3/26 | 0.06 | 44.71 | 11.34 | 4.03E-05 | **9.32E-04** | 4.67E-04 | 3 |
| Deep S-wave | GO:0045165 | cell fate commitment | 5/26 | 0.02 | 12.29 | 7.26 | 4.55E-05 | **1.03E-03** | 5.18E-04 | 5 |
| Deep S-wave | GO:0060986 | endocrine hormone secretion | 3/26 | 0.05 | 37.77 | 10.39 | 6.69E-05 | **1.50E-03** | 7.49E-04 | 3 |
| Deep S-wave | GO:0048638 | regulation of developmental growth | 5/26 | 0.02 | 11.23 | 6.89 | 6.98E-05 | **1.53E-03** | 7.68E-04 | 5 |
| Deep S-wave | GO:0051147 | regulation of muscle cell differentiation | 4/26 | 0.02 | 17.60 | 7.95 | 7.25E-05 | **1.57E-03** | 7.85E-04 | 4 |
| Deep S-wave | GO:0060038 | cardiac muscle cell proliferation | 3/26 | 0.05 | 35.91 | 10.11 | 7.78E-05 | **1.65E-03** | 8.29E-04 | 3 |
| Deep S-wave | GO:0055015 | ventricular cardiac muscle cell development | 2/26 | 0.20 | 146.05 | 16.99 | 8.06E-05 | **1.65E-03** | 8.29E-04 | 2 |
| Deep S-wave | GO:0060371 | regulation of atrial cardiac muscle cell membrane depolarization | 2/26 | 0.20 | 146.05 | 16.99 | 8.06E-05 | **1.65E-03** | 8.29E-04 | 2 |
| Deep S-wave | GO:0086002 | cardiac muscle cell action potential involved in contraction | 3/26 | 0.05 | 35.33 | 10.03 | 8.17E-05 | **1.65E-03** | 8.29E-04 | 3 |
| Deep S-wave | GO:0030509 | BMP signaling pathway | 4/26 | 0.02 | 16.98 | 7.80 | 8.32E-05 | **1.66E-03** | 8.31E-04 | 4 |
| Deep S-wave | GO:0003229 | ventricular cardiac muscle tissue development | 3/26 | 0.05 | 34.77 | 9.94 | 8.57E-05 | **1.68E-03** | 8.44E-04 | 3 |
| Deep S-wave | GO:0046661 | male sex differentiation | 4/26 | 0.02 | 16.69 | 7.72 | 8.90E-05 | **1.72E-03** | 8.63E-04 | 4 |
| Deep S-wave | GO:0001508 | action potential | 4/26 | 0.02 | 16.50 | 7.67 | 9.30E-05 | **1.77E-03** | 8.88E-04 | 4 |
| Deep S-wave | GO:0060920 | cardiac pacemaker cell differentiation | 2/26 | 0.18 | 132.77 | 16.19 | 9.84E-05 | **1.77E-03** | 8.88E-04 | 2 |
| Deep S-wave | GO:0086016 | AV node cell action potential | 2/26 | 0.18 | 132.77 | 16.19 | 9.84E-05 | **1.77E-03** | 8.88E-04 | 2 |
| Deep S-wave | GO:0086027 | AV node cell to bundle of His cell signaling | 2/26 | 0.18 | 132.77 | 16.19 | 9.84E-05 | **1.77E-03** | 8.88E-04 | 2 |
| Deep S-wave | GO:0099624 | atrial cardiac muscle cell membrane repolarization | 2/26 | 0.18 | 132.77 | 16.19 | 9.84E-05 | **1.77E-03** | 8.88E-04 | 2 |
| Deep S-wave | GO:0035265 | organ growth | 4/26 | 0.02 | 16.14 | 7.58 | 1.01E-04 | **1.80E-03** | 9.02E-04 | 4 |
| Deep S-wave | GO:0071772 | response to BMP | 4/26 | 0.02 | 15.87 | 7.51 | 1.08E-04 | **1.87E-03** | 9.35E-04 | 4 |
| Deep S-wave | GO:0071773 | cellular response to BMP stimulus | 4/26 | 0.02 | 15.87 | 7.51 | 1.08E-04 | **1.87E-03** | 9.35E-04 | 4 |
| Deep S-wave | GO:0048645 | animal organ formation | 3/26 | 0.04 | 31.30 | 9.40 | 1.17E-04 | **1.96E-03** | 9.83E-04 | 3 |
| Deep S-wave | GO:0003163 | sinoatrial node development | 2/26 | 0.17 | 121.71 | 15.49 | 1.18E-04 | **1.96E-03** | 9.83E-04 | 2 |
| Deep S-wave | GO:0086067 | AV node cell to bundle of His cell communication | 2/26 | 0.17 | 121.71 | 15.49 | 1.18E-04 | **1.96E-03** | 9.83E-04 | 2 |
| Deep S-wave | GO:0003281 | ventricular septum development | 3/26 | 0.04 | 29.60 | 9.13 | 1.39E-04 | **2.26E-03** | 1.13E-03 | 3 |
| Deep S-wave | GO:0036302 | atrioventricular canal development | 2/26 | 0.15 | 112.34 | 14.87 | 1.39E-04 | **2.26E-03** | 1.13E-03 | 2 |
| Deep S-wave | GO:0030239 | myofibril assembly | 3/26 | 0.04 | 28.45 | 8.94 | 1.56E-04 | **2.49E-03** | 1.25E-03 | 3 |
| Deep S-wave | GO:0060911 | cardiac cell fate commitment | 2/26 | 0.14 | 104.32 | 14.32 | 1.62E-04 | **2.57E-03** | 1.29E-03 | 2 |
| Deep S-wave | GO:0051145 | smooth muscle cell differentiation | 3/26 | 0.04 | 27.73 | 8.82 | 1.68E-04 | **2.63E-03** | 1.32E-03 | 3 |
| Deep S-wave | GO:0060390 | regulation of SMAD protein signal transduction | 3/26 | 0.04 | 27.38 | 8.76 | 1.75E-04 | **2.69E-03** | 1.35E-03 | 3 |
| Deep S-wave | GO:0141091 | transforming growth factor beta receptor superfamily signaling pathway | 5/26 | 0.01 | 9.20 | 6.11 | 1.78E-04 | **2.70E-03** | 1.35E-03 | 5 |
| Deep S-wave | GO:0001711 | endodermal cell fate commitment | 2/26 | 0.13 | 97.36 | 13.83 | 1.87E-04 | **2.70E-03** | 1.35E-03 | 2 |
| Deep S-wave | GO:0055012 | ventricular cardiac muscle cell differentiation | 2/26 | 0.13 | 97.36 | 13.83 | 1.87E-04 | **2.70E-03** | 1.35E-03 | 2 |
| Deep S-wave | GO:0060347 | heart trabecula formation | 2/26 | 0.13 | 97.36 | 13.83 | 1.87E-04 | **2.70E-03** | 1.35E-03 | 2 |
| Deep S-wave | GO:0071696 | ectodermal placode development | 2/26 | 0.13 | 97.36 | 13.83 | 1.87E-04 | **2.70E-03** | 1.35E-03 | 2 |
| Deep S-wave | GO:0086069 | bundle of His cell to Purkinje myocyte communication | 2/26 | 0.13 | 97.36 | 13.83 | 1.87E-04 | **2.70E-03** | 1.35E-03 | 2 |
| Deep S-wave | GO:0031032 | actomyosin structure organization | 4/26 | 0.02 | 13.52 | 6.85 | 2.00E-04 | **2.82E-03** | 1.41E-03 | 4 |
| Deep S-wave | GO:0050679 | positive regulation of epithelial cell proliferation | 4/26 | 0.02 | 13.52 | 6.85 | 2.00E-04 | **2.82E-03** | 1.41E-03 | 4 |
| Deep S-wave | GO:0014855 | striated muscle cell proliferation | 3/26 | 0.04 | 25.77 | 8.48 | 2.09E-04 | **2.88E-03** | 1.44E-03 | 3 |
| Deep S-wave | GO:0086003 | cardiac muscle cell contraction | 3/26 | 0.04 | 25.77 | 8.48 | 2.09E-04 | **2.88E-03** | 1.44E-03 | 3 |
| Deep S-wave | GO:0001570 | vasculogenesis | 3/26 | 0.03 | 25.47 | 8.42 | 2.16E-04 | **2.95E-03** | 1.48E-03 | 3 |
| Deep S-wave | GO:0030900 | forebrain development | 5/26 | 0.01 | 8.78 | 5.94 | 2.22E-04 | **2.99E-03** | 1.50E-03 | 5 |
| Deep S-wave | GO:0042693 | muscle cell fate commitment | 2/26 | 0.12 | 85.91 | 12.97 | 2.42E-04 | **3.24E-03** | 1.62E-03 | 2 |
| Deep S-wave | GO:0046184 | aldehyde biosynthetic process | 2/26 | 0.11 | 81.14 | 12.60 | 2.72E-04 | **3.57E-03** | 1.79E-03 | 2 |
| Deep S-wave | GO:0050886 | endocrine process | 3/26 | 0.03 | 23.56 | 8.07 | 2.73E-04 | **3.57E-03** | 1.79E-03 | 3 |
| Deep S-wave | GO:0042475 | odontogenesis of dentin-containing tooth | 3/26 | 0.03 | 23.31 | 8.03 | 2.81E-04 | **3.65E-03** | 1.83E-03 | 3 |
| Deep S-wave | GO:0010660 | regulation of muscle cell apoptotic process | 3/26 | 0.03 | 23.06 | 7.98 | 2.90E-04 | **3.67E-03** | 1.84E-03 | 3 |
| Deep S-wave | GO:0045666 | positive regulation of neuron differentiation | 3/26 | 0.03 | 22.82 | 7.94 | 2.99E-04 | **3.67E-03** | 1.84E-03 | 3 |
| Deep S-wave | GO:0055003 | cardiac myofibril assembly | 2/26 | 0.11 | 76.87 | 12.25 | 3.04E-04 | **3.67E-03** | 1.84E-03 | 2 |
| Deep S-wave | GO:0086014 | atrial cardiac muscle cell action potential | 2/26 | 0.11 | 76.87 | 12.25 | 3.04E-04 | **3.67E-03** | 1.84E-03 | 2 |
| Deep S-wave | GO:0086026 | atrial cardiac muscle cell to AV node cell signaling | 2/26 | 0.11 | 76.87 | 12.25 | 3.04E-04 | **3.67E-03** | 1.84E-03 | 2 |
| Deep S-wave | GO:0086066 | atrial cardiac muscle cell to AV node cell communication | 2/26 | 0.11 | 76.87 | 12.25 | 3.04E-04 | **3.67E-03** | 1.84E-03 | 2 |
| Deep S-wave | GO:0051153 | regulation of striated muscle cell differentiation | 3/26 | 0.03 | 22.58 | 7.89 | 3.09E-04 | **3.67E-03** | 1.84E-03 | 3 |
| Deep S-wave | GO:0051899 | membrane depolarization | 3/26 | 0.03 | 22.58 | 7.89 | 3.09E-04 | **3.67E-03** | 1.84E-03 | 3 |
| Deep S-wave | GO:0060395 | SMAD protein signal transduction | 3/26 | 0.03 | 22.58 | 7.89 | 3.09E-04 | **3.67E-03** | 1.84E-03 | 3 |
| Deep S-wave | GO:0048732 | gland development | 5/26 | 0.01 | 8.11 | 5.66 | 3.19E-04 | **3.76E-03** | 1.88E-03 | 5 |
| Deep S-wave | GO:0003215 | cardiac right ventricle morphogenesis | 2/26 | 0.10 | 73.02 | 11.93 | 3.37E-04 | **3.91E-03** | 1.96E-03 | 2 |
| Deep S-wave | GO:0035930 | corticosteroid hormone secretion | 2/26 | 0.10 | 73.02 | 11.93 | 3.37E-04 | **3.91E-03** | 1.96E-03 | 2 |
| Deep S-wave | GO:0010657 | muscle cell apoptotic process | 3/26 | 0.03 | 21.69 | 7.72 | 3.48E-04 | **3.99E-03** | 2.00E-03 | 3 |
| Deep S-wave | GO:0048863 | stem cell differentiation | 4/26 | 0.02 | 11.64 | 6.28 | 3.55E-04 | **3.99E-03** | 2.00E-03 | 4 |
| Deep S-wave | GO:0003300 | cardiac muscle hypertrophy | 3/26 | 0.03 | 21.48 | 7.68 | 3.58E-04 | **3.99E-03** | 2.00E-03 | 3 |
| Deep S-wave | GO:0035282 | segmentation | 3/26 | 0.03 | 21.48 | 7.68 | 3.58E-04 | **3.99E-03** | 2.00E-03 | 3 |
| Deep S-wave | GO:0033002 | muscle cell proliferation | 4/26 | 0.02 | 11.59 | 6.27 | 3.60E-04 | **3.99E-03** | 2.00E-03 | 4 |
| Deep S-wave | GO:0007413 | axonal fasciculation | 2/26 | 0.10 | 69.55 | 11.64 | 3.73E-04 | **4.06E-03** | 2.03E-03 | 2 |
| Deep S-wave | GO:0106030 | neuron projection fasciculation | 2/26 | 0.10 | 69.55 | 11.64 | 3.73E-04 | **4.06E-03** | 2.03E-03 | 2 |
| Deep S-wave | GO:0014897 | striated muscle hypertrophy | 3/26 | 0.03 | 20.86 | 7.56 | 3.90E-04 | **4.21E-03** | 2.11E-03 | 3 |
| Deep S-wave | GO:0086012 | membrane depolarization during cardiac muscle cell action potential | 2/26 | 0.09 | 66.38 | 11.36 | 4.10E-04 | **4.34E-03** | 2.17E-03 | 2 |
| Deep S-wave | GO:0014896 | muscle hypertrophy | 3/26 | 0.03 | 20.47 | 7.48 | 4.12E-04 | **4.34E-03** | 2.17E-03 | 3 |
| Deep S-wave | GO:0032526 | response to retinoic acid | 3/26 | 0.03 | 20.47 | 7.48 | 4.12E-04 | **4.34E-03** | 2.17E-03 | 3 |
| Deep S-wave | GO:0043269 | regulation of monoatomic ion transport | 5/26 | 0.01 | 7.61 | 5.43 | 4.29E-04 | **4.48E-03** | 2.25E-03 | 5 |
| Deep S-wave | GO:0001708 | cell fate specification | 3/26 | 0.03 | 19.92 | 7.37 | 4.46E-04 | **4.61E-03** | 2.31E-03 | 3 |
| Deep S-wave | GO:0031290 | retinal ganglion cell axon guidance | 2/26 | 0.09 | 63.50 | 11.11 | 4.48E-04 | **4.61E-03** | 2.31E-03 | 2 |
| Deep S-wave | GO:0030539 | male genitalia development | 2/26 | 0.08 | 60.85 | 10.86 | 4.89E-04 | **4.99E-03** | 2.50E-03 | 2 |
| Deep S-wave | GO:0070252 | actin-mediated cell contraction | 3/26 | 0.03 | 19.05 | 7.19 | 5.08E-04 | **5.15E-03** | 2.58E-03 | 3 |
| Deep S-wave | GO:0007350 | blastoderm segmentation | 2/26 | 0.08 | 58.42 | 10.64 | 5.31E-04 | **5.29E-03** | 2.65E-03 | 2 |
| Deep S-wave | GO:0060307 | regulation of ventricular cardiac muscle cell membrane repolarization | 2/26 | 0.08 | 58.42 | 10.64 | 5.31E-04 | **5.29E-03** | 2.65E-03 | 2 |
| Deep S-wave | GO:0043500 | muscle adaptation | 3/26 | 0.02 | 17.96 | 6.96 | 6.04E-04 | **5.98E-03** | 3.00E-03 | 3 |
| Deep S-wave | GO:0060343 | trabecula formation | 2/26 | 0.07 | 54.09 | 10.22 | 6.20E-04 | **6.08E-03** | 3.05E-03 | 2 |
| Deep S-wave | GO:0007548 | sex differentiation | 4/26 | 0.01 | 10.00 | 5.74 | 6.27E-04 | **6.11E-03** | 3.06E-03 | 4 |
| Deep S-wave | GO:0030278 | regulation of ossification | 3/26 | 0.02 | 17.53 | 6.86 | 6.48E-04 | **6.27E-03** | 3.14E-03 | 3 |
| Deep S-wave | GO:0035929 | steroid hormone secretion | 2/26 | 0.07 | 52.16 | 10.03 | 6.67E-04 | **6.31E-03** | 3.16E-03 | 2 |
| Deep S-wave | GO:0150146 | cell junction disassembly | 2/26 | 0.07 | 52.16 | 10.03 | 6.67E-04 | **6.31E-03** | 3.16E-03 | 2 |
| Deep S-wave | GO:1903779 | regulation of cardiac conduction | 2/26 | 0.07 | 52.16 | 10.03 | 6.67E-04 | **6.31E-03** | 3.16E-03 | 2 |
| Deep S-wave | GO:0098773 | skin epidermis development | 3/26 | 0.02 | 16.60 | 6.66 | 7.60E-04 | **7.09E-03** | 3.55E-03 | 3 |
| Deep S-wave | GO:0003309 | type B pancreatic cell differentiation | 2/26 | 0.07 | 48.68 | 9.68 | 7.66E-04 | **7.09E-03** | 3.55E-03 | 2 |
| Deep S-wave | GO:0099623 | regulation of cardiac muscle cell membrane repolarization | 2/26 | 0.07 | 48.68 | 9.68 | 7.66E-04 | **7.09E-03** | 3.55E-03 | 2 |
| Deep S-wave | GO:0048608 | reproductive structure development | 4/26 | 0.01 | 9.45 | 5.55 | 7.75E-04 | **7.13E-03** | 3.57E-03 | 4 |
| Deep S-wave | GO:0061458 | reproductive system development | 4/26 | 0.01 | 9.33 | 5.50 | 8.13E-04 | **7.36E-03** | 3.69E-03 | 4 |
| Deep S-wave | GO:0099625 | ventricular cardiac muscle cell membrane repolarization | 2/26 | 0.06 | 47.11 | 9.51 | 8.18E-04 | **7.36E-03** | 3.69E-03 | 2 |
| Deep S-wave | GO:0150117 | positive regulation of cell-substrate junction organization | 2/26 | 0.06 | 47.11 | 9.51 | 8.18E-04 | **7.36E-03** | 3.69E-03 | 2 |
| Deep S-wave | GO:0042476 | odontogenesis | 3/26 | 0.02 | 16.11 | 6.55 | 8.28E-04 | **7.40E-03** | 3.71E-03 | 3 |
| Deep S-wave | GO:0048565 | digestive tract development | 3/26 | 0.02 | 15.99 | 6.52 | 8.46E-04 | **7.51E-03** | 3.76E-03 | 3 |
| Deep S-wave | GO:0035270 | endocrine system development | 3/26 | 0.02 | 15.87 | 6.49 | 8.64E-04 | **7.62E-03** | 3.82E-03 | 3 |
| Deep S-wave | GO:0060045 | positive regulation of cardiac muscle cell proliferation | 2/26 | 0.06 | 45.64 | 9.36 | 8.72E-04 | **7.63E-03** | 3.82E-03 | 2 |
| Deep S-wave | GO:0007498 | mesoderm development | 3/26 | 0.02 | 15.65 | 6.44 | 9.01E-04 | **7.63E-03** | 3.82E-03 | 3 |
| Deep S-wave | GO:0010927 | cellular component assembly involved in morphogenesis | 3/26 | 0.02 | 15.65 | 6.44 | 9.01E-04 | **7.63E-03** | 3.82E-03 | 3 |
| Deep S-wave | GO:0030048 | actin filament-based movement | 3/26 | 0.02 | 15.65 | 6.44 | 9.01E-04 | **7.63E-03** | 3.82E-03 | 3 |
| Deep S-wave | GO:0032989 | cellular anatomical entity morphogenesis | 3/26 | 0.02 | 15.65 | 6.44 | 9.01E-04 | **7.63E-03** | 3.82E-03 | 3 |
| Deep S-wave | GO:0046328 | regulation of JNK cascade | 3/26 | 0.02 | 15.65 | 6.44 | 9.01E-04 | **7.63E-03** | 3.82E-03 | 3 |
| Deep S-wave | GO:0060795 | cell fate commitment involved in formation of primary germ layer | 2/26 | 0.06 | 44.26 | 9.21 | 9.28E-04 | **7.71E-03** | 3.86E-03 | 2 |
| Deep S-wave | GO:0061384 | heart trabecula morphogenesis | 2/26 | 0.06 | 44.26 | 9.21 | 9.28E-04 | **7.71E-03** | 3.86E-03 | 2 |
| Deep S-wave | GO:1905207 | regulation of cardiocyte differentiation | 2/26 | 0.06 | 44.26 | 9.21 | 9.28E-04 | **7.71E-03** | 3.86E-03 | 2 |
| Deep S-wave | GO:0090092 | regulation of transmembrane receptor protein serine/threonine kinase signaling pathway | 4/26 | 0.01 | 8.96 | 5.37 | 9.46E-04 | **7.81E-03** | 3.92E-03 | 4 |
| Deep S-wave | GO:0060914 | heart formation | 2/26 | 0.06 | 41.73 | 8.93 | 1.04E-03 | **8.56E-03** | 4.29E-03 | 2 |
| Deep S-wave | GO:0055123 | digestive system development | 3/26 | 0.02 | 14.80 | 6.24 | 1.06E-03 | **8.62E-03** | 4.32E-03 | 3 |
| Deep S-wave | GO:0014074 | response to purine-containing compound | 3/26 | 0.02 | 14.60 | 6.19 | 1.10E-03 | **8.72E-03** | 4.37E-03 | 3 |
| Deep S-wave | GO:0050714 | positive regulation of protein secretion | 3/26 | 0.02 | 14.60 | 6.19 | 1.10E-03 | **8.72E-03** | 4.37E-03 | 3 |
| Deep S-wave | GO:0010765 | positive regulation of sodium ion transport | 2/26 | 0.06 | 40.57 | 8.80 | 1.10E-03 | **8.72E-03** | 4.37E-03 | 2 |
| Deep S-wave | GO:0060317 | cardiac epithelial to mesenchymal transition | 2/26 | 0.06 | 40.57 | 8.80 | 1.10E-03 | **8.72E-03** | 4.37E-03 | 2 |
| Deep S-wave | GO:0086005 | ventricular cardiac muscle cell action potential | 2/26 | 0.06 | 40.57 | 8.80 | 1.10E-03 | **8.72E-03** | 4.37E-03 | 2 |
| Deep S-wave | GO:0010661 | positive regulation of muscle cell apoptotic process | 2/26 | 0.05 | 39.47 | 8.67 | 1.17E-03 | **9.10E-03** | 4.56E-03 | 2 |
| Deep S-wave | GO:0035883 | enteroendocrine cell differentiation | 2/26 | 0.05 | 39.47 | 8.67 | 1.17E-03 | **9.10E-03** | 4.56E-03 | 2 |
| Deep S-wave | GO:0045823 | positive regulation of heart contraction | 2/26 | 0.05 | 38.43 | 8.55 | 1.23E-03 | **9.49E-03** | 4.75E-03 | 2 |
| Deep S-wave | GO:0055023 | positive regulation of cardiac muscle tissue growth | 2/26 | 0.05 | 38.43 | 8.55 | 1.23E-03 | **9.49E-03** | 4.75E-03 | 2 |
| Deep S-wave | GO:0034765 | regulation of monoatomic ion transmembrane transport | 4/26 | 0.01 | 8.25 | 5.10 | 1.28E-03 | **9.85E-03** | 4.93E-03 | 4 |
| Deep S-wave | GO:1903524 | positive regulation of blood circulation | 2/26 | 0.05 | 37.45 | 8.44 | 1.30E-03 | **9.87E-03** | 4.95E-03 | 2 |
| Deep S-wave | GO:0035886 | vascular associated smooth muscle cell differentiation | 2/26 | 0.05 | 36.51 | 8.33 | 1.36E-03 | **1.03E-02** | 5.14E-03 | 2 |
| Deep S-wave | GO:0086091 | regulation of heart rate by cardiac conduction | 2/26 | 0.05 | 36.51 | 8.33 | 1.36E-03 | **1.03E-02** | 5.14E-03 | 2 |
| Deep S-wave | GO:0007517 | muscle organ development | 4/26 | 0.01 | 7.92 | 4.97 | 1.50E-03 | **1.11E-02** | 5.54E-03 | 4 |
| Deep S-wave | GO:0060306 | regulation of membrane repolarization | 2/26 | 0.05 | 34.77 | 8.11 | 1.50E-03 | **1.11E-02** | 5.54E-03 | 2 |
| Deep S-wave | GO:0060421 | positive regulation of heart growth | 2/26 | 0.05 | 34.77 | 8.11 | 1.50E-03 | **1.11E-02** | 5.54E-03 | 2 |
| Deep S-wave | GO:0099622 | cardiac muscle cell membrane repolarization | 2/26 | 0.05 | 34.77 | 8.11 | 1.50E-03 | **1.11E-02** | 5.54E-03 | 2 |
| Deep S-wave | GO:0048639 | positive regulation of developmental growth | 3/26 | 0.02 | 12.81 | 5.75 | 1.60E-03 | **1.17E-02** | 5.88E-03 | 3 |
| Deep S-wave | GO:0030501 | positive regulation of bone mineralization | 2/26 | 0.05 | 33.19 | 7.92 | 1.65E-03 | **1.20E-02** | 6.01E-03 | 2 |
| Deep S-wave | GO:0090287 | regulation of cellular response to growth factor stimulus | 4/26 | 0.01 | 7.67 | 4.87 | 1.68E-03 | **1.22E-02** | 6.10E-03 | 4 |
| Deep S-wave | GO:0007254 | JNK cascade | 3/26 | 0.02 | 12.38 | 5.63 | 1.77E-03 | **1.27E-02** | 6.38E-03 | 3 |
| Deep S-wave | GO:0008038 | neuron recognition | 2/26 | 0.04 | 31.75 | 7.73 | 1.80E-03 | **1.28E-02** | 6.42E-03 | 2 |
| Deep S-wave | GO:0031018 | endocrine pancreas development | 2/26 | 0.04 | 31.75 | 7.73 | 1.80E-03 | **1.28E-02** | 6.42E-03 | 2 |
| Deep S-wave | GO:0055010 | ventricular cardiac muscle tissue morphogenesis | 2/26 | 0.04 | 31.07 | 7.64 | 1.88E-03 | **1.33E-02** | 6.65E-03 | 2 |
| Deep S-wave | GO:0008544 | epidermis development | 4/26 | 0.01 | 7.43 | 4.77 | 1.88E-03 | **1.33E-02** | 6.65E-03 | 4 |
| Deep S-wave | GO:0048806 | genitalia development | 2/26 | 0.04 | 30.43 | 7.56 | 1.96E-03 | **1.36E-02** | 6.83E-03 | 2 |
| Deep S-wave | GO:0061383 | trabecula morphogenesis | 2/26 | 0.04 | 30.43 | 7.56 | 1.96E-03 | **1.36E-02** | 6.83E-03 | 2 |
| Deep S-wave | GO:0035725 | sodium ion transmembrane transport | 3/26 | 0.02 | 11.65 | 5.44 | 2.10E-03 | **1.45E-02** | 7.25E-03 | 3 |
| Deep S-wave | GO:0050678 | regulation of epithelial cell proliferation | 4/26 | 0.01 | 7.19 | 4.67 | 2.12E-03 | **1.45E-02** | 7.25E-03 | 4 |
| Deep S-wave | GO:0003254 | regulation of membrane depolarization | 2/26 | 0.04 | 29.21 | 7.40 | 2.12E-03 | **1.45E-02** | 7.25E-03 | 2 |
| Deep S-wave | GO:0060976 | coronary vasculature development | 2/26 | 0.04 | 29.21 | 7.40 | 2.12E-03 | **1.45E-02** | 7.25E-03 | 2 |
| Deep S-wave | GO:0010959 | regulation of metal ion transport | 4/26 | 0.01 | 7.16 | 4.66 | 2.16E-03 | **1.47E-02** | 7.34E-03 | 4 |
| Deep S-wave | GO:0043457 | regulation of cellular respiration | 2/26 | 0.04 | 28.64 | 7.32 | 2.21E-03 | **1.49E-02** | 7.46E-03 | 2 |
| Deep S-wave | GO:0003197 | endocardial cushion development | 2/26 | 0.04 | 28.09 | 7.24 | 2.29E-03 | **1.51E-02** | 7.57E-03 | 2 |
| Deep S-wave | GO:0035987 | endodermal cell differentiation | 2/26 | 0.04 | 28.09 | 7.24 | 2.29E-03 | **1.51E-02** | 7.57E-03 | 2 |
| Deep S-wave | GO:0045214 | sarcomere organization | 2/26 | 0.04 | 28.09 | 7.24 | 2.29E-03 | **1.51E-02** | 7.57E-03 | 2 |
| Deep S-wave | GO:0140353 | lipid export from cell | 2/26 | 0.04 | 28.09 | 7.24 | 2.29E-03 | **1.51E-02** | 7.57E-03 | 2 |
| Deep S-wave | GO:0045664 | regulation of neuron differentiation | 3/26 | 0.02 | 11.29 | 5.34 | 2.30E-03 | **1.51E-02** | 7.57E-03 | 3 |

| | | | | | | | | | | |
|---|---|---|---|---|---|---|---|---|---|---|
| Deep S-wave | GO:0010665 | regulation of cardiac muscle cell apoptotic process | 2/26 | 0.04 | 27.05 | 7.10 | 2.47E-03 | **1.60E-02** | 8.02E-03 | 2 |
| Deep S-wave | GO:0046622 | positive regulation of organ growth | 2/26 | 0.04 | 27.05 | 7.10 | 2.47E-03 | **1.60E-02** | 8.02E-03 | 2 |
| Deep S-wave | GO:0070169 | positive regulation of biomineral tissue development | 2/26 | 0.04 | 27.05 | 7.10 | 2.47E-03 | **1.60E-02** | 8.02E-03 | 2 |
| Deep S-wave | GO:0140694 | non-membrane-bounded organelle assembly | 4/26 | 0.01 | 6.87 | 4.53 | 2.50E-03 | **1.61E-02** | 8.09E-03 | 4 |
| Deep S-wave | GO:0045778 | positive regulation of ossification | 2/26 | 0.04 | 26.55 | 7.03 | 2.56E-03 | **1.64E-02** | 8.23E-03 | 2 |
| Deep S-wave | GO:0021953 | central nervous system neuron differentiation | 3/26 | 0.01 | 10.79 | 5.19 | 2.61E-03 | **1.66E-02** | 8.32E-03 | 3 |
| Deep S-wave | GO:0003002 | regionalization | 4/26 | 0.01 | 6.79 | 4.50 | 2.61E-03 | **1.66E-02** | 8.32E-03 | 4 |
| Deep S-wave | GO:0010659 | cardiac muscle cell apoptotic process | 2/26 | 0.04 | 25.62 | 6.89 | 2.75E-03 | **1.72E-02** | 8.62E-03 | 2 |
| Deep S-wave | GO:0010662 | regulation of striated muscle cell apoptotic process | 2/26 | 0.04 | 25.62 | 6.89 | 2.75E-03 | **1.72E-02** | 8.62E-03 | 2 |
| Deep S-wave | GO:0050982 | detection of mechanical stimulus | 2/26 | 0.04 | 25.62 | 6.89 | 2.75E-03 | **1.72E-02** | 8.62E-03 | 2 |
| Deep S-wave | GO:0086009 | membrane repolarization | 2/26 | 0.03 | 25.18 | 6.83 | 2.84E-03 | **1.77E-02** | 8.88E-03 | 2 |
| Deep S-wave | GO:0010658 | striated muscle cell apoptotic process | 2/26 | 0.03 | 24.34 | 6.71 | 3.04E-03 | **1.88E-02** | 9.45E-03 | 2 |
| Deep S-wave | GO:0043270 | positive regulation of monoatomic ion transport | 3/26 | 0.01 | 10.19 | 5.02 | 3.07E-03 | **1.90E-02** | 9.50E-03 | 3 |
| Deep S-wave | GO:0001706 | endoderm formation | 2/26 | 0.03 | 23.94 | 6.65 | 3.14E-03 | **1.93E-02** | 9.67E-03 | 2 |
| Deep S-wave | GO:0001503 | ossification | 4/26 | 0.01 | 6.41 | 4.33 | 3.23E-03 | **1.97E-02** | 9.89E-03 | 4 |
| Deep S-wave | GO:0048568 | embryonic organ development | 4/26 | 0.01 | 6.38 | 4.31 | 3.28E-03 | **2.00E-02** | 1.00E-02 | 4 |
| Deep S-wave | GO:0042391 | regulation of membrane potential | 4/26 | 0.01 | 6.27 | 4.26 | 3.49E-03 | **2.11E-02** | 1.06E-02 | 4 |
| Deep S-wave | GO:0071222 | cellular response to lipopolysaccharide | 3/26 | 0.01 | 9.61 | 4.84 | 3.62E-03 | **2.18E-02** | 1.09E-02 | 3 |
| Deep S-wave | GO:0001947 | heart looping | 2/26 | 0.03 | 22.13 | 6.37 | 3.67E-03 | **2.20E-02** | 1.10E-02 | 2 |
| Deep S-wave | GO:0007389 | pattern specification process | 4/26 | 0.01 | 6.14 | 4.20 | 3.76E-03 | **2.25E-02** | 1.13E-02 | 4 |
| Deep S-wave | GO:0150116 | regulation of cell-substrate junction organization | 2/26 | 0.03 | 21.48 | 6.26 | 3.89E-03 | **2.31E-02** | 1.16E-02 | 2 |
| Deep S-wave | GO:0050673 | epithelial cell proliferation | 4/26 | 0.01 | 6.06 | 4.17 | 3.94E-03 | **2.33E-02** | 1.17E-02 | 4 |
| Deep S-wave | GO:0001933 | negative regulation of protein phosphorylation | 3/26 | 0.01 | 9.28 | 4.74 | 3.99E-03 | **2.35E-02** | 1.18E-02 | 3 |
| Deep S-wave | GO:0034762 | regulation of transmembrane transport | 4/26 | 0.01 | 6.00 | 4.14 | 4.08E-03 | **2.39E-02** | 1.20E-02 | 4 |
| Deep S-wave | GO:0003208 | cardiac ventricle morphogenesis | 2/26 | 0.03 | 20.57 | 6.12 | 4.23E-03 | **2.46E-02** | 1.23E-02 | 2 |
| Deep S-wave | GO:0061371 | determination of heart left/right asymmetry | 2/26 | 0.03 | 20.57 | 6.12 | 4.23E-03 | **2.46E-02** | 1.23E-02 | 2 |
| Deep S-wave | GO:0071219 | cellular response to molecule of bacterial origin | 3/26 | 0.01 | 9.05 | 4.67 | 4.28E-03 | **2.48E-02** | 1.24E-02 | 3 |
| Deep S-wave | GO:0003143 | embryonic heart tube morphogenesis | 2/26 | 0.03 | 20.28 | 6.07 | 4.35E-03 | **2.50E-02** | 1.25E-02 | 2 |
| Deep S-wave | GO:1903829 | positive regulation of protein localization | 4/26 | 0.01 | 5.88 | 4.08 | 4.39E-03 | **2.52E-02** | 1.26E-02 | 4 |
| Deep S-wave | GO:0002067 | glandular epithelial cell differentiation | 2/26 | 0.03 | 20.01 | 6.02 | 4.46E-03 | **2.55E-02** | 1.28E-02 | 2 |
| Deep S-wave | GO:0071260 | cellular response to mechanical stimulus | 2/26 | 0.03 | 19.74 | 5.98 | 4.58E-03 | **2.61E-02** | 1.31E-02 | 2 |
| Deep S-wave | GO:0003170 | heart valve development | 2/26 | 0.03 | 19.47 | 5.94 | 4.71E-03 | **2.65E-02** | 1.33E-02 | 2 |
| Deep S-wave | GO:0071496 | cellular response to external stimulus | 2/26 | 0.03 | 19.47 | 5.94 | 4.71E-03 | **2.65E-02** | 1.33E-02 | 2 |
| Deep S-wave | GO:0006081 | cellular aldehyde metabolic process | 2/26 | 0.03 | 19.22 | 5.89 | 4.83E-03 | **2.71E-02** | 1.36E-02 | 2 |
| Deep S-wave | GO:0009880 | embryonic pattern specification | 2/26 | 0.03 | 18.97 | 5.85 | 4.95E-03 | **2.77E-02** | 1.39E-02 | 2 |
| Deep S-wave | GO:0042326 | negative regulation of phosphorylation | 3/26 | 0.01 | 8.56 | 4.51 | 5.01E-03 | **2.79E-02** | 1.40E-02 | 3 |
| Deep S-wave | GO:0051222 | positive regulation of protein transport | 3/26 | 0.01 | 8.52 | 4.50 | 5.06E-03 | **2.80E-02** | 1.40E-02 | 3 |
| Deep S-wave | GO:0048332 | mesoderm morphogenesis | 2/26 | 0.03 | 18.72 | 5.81 | 5.08E-03 | **2.80E-02** | 1.40E-02 | 2 |
| Deep S-wave | GO:0045927 | positive regulation of growth | 3/26 | 0.01 | 8.46 | 4.48 | 5.17E-03 | **2.84E-02** | 1.42E-02 | 3 |
| Deep S-wave | GO:0031016 | pancreas development | 2/26 | 0.03 | 18.49 | 5.77 | 5.21E-03 | **2.85E-02** | 1.43E-02 | 2 |
| Deep S-wave | GO:0002028 | regulation of sodium ion transport | 2/26 | 0.02 | 17.81 | 5.65 | 5.60E-03 | **3.04E-02** | 1.52E-02 | 2 |
| Deep S-wave | GO:0030500 | regulation of bone mineralization | 2/26 | 0.02 | 17.81 | 5.65 | 5.60E-03 | **3.04E-02** | 1.52E-02 | 2 |
| Deep S-wave | GO:1901888 | regulation of cell junction assembly | 3/26 | 0.01 | 8.17 | 4.38 | 5.69E-03 | **3.07E-02** | 1.54E-02 | 3 |
| Deep S-wave | GO:0071901 | negative regulation of protein serine/threonine kinase activity | 2/26 | 0.02 | 17.60 | 5.61 | 5.73E-03 | **3.08E-02** | 1.54E-02 | 2 |
| Deep S-wave | GO:0071216 | cellular response to biotic stimulus | 3/26 | 0.01 | 8.14 | 4.37 | 5.75E-03 | **3.08E-02** | 1.54E-02 | 3 |
| Deep S-wave | GO:2000736 | regulation of stem cell differentiation | 2/26 | 0.02 | 17.39 | 5.57 | 5.87E-03 | **3.13E-02** | 1.57E-02 | 2 |
| Deep S-wave | GO:0050708 | regulation of protein secretion | 3/26 | 0.01 | 8.05 | 4.34 | 5.93E-03 | **3.15E-02** | 1.58E-02 | 3 |
| Deep S-wave | GO:0048762 | mesenchymal cell differentiation | 3/26 | 0.01 | 8.00 | 4.32 | 6.05E-03 | **3.20E-02** | 1.60E-02 | 3 |
| Deep S-wave | GO:0035050 | embryonic heart tube development | 2/26 | 0.02 | 16.98 | 5.50 | 6.14E-03 | **3.24E-02** | 1.62E-02 | 2 |
| Deep S-wave | GO:0007492 | endoderm development | 2/26 | 0.02 | 16.79 | 5.47 | 6.28E-03 | **3.30E-02** | 1.65E-02 | 2 |
| Deep S-wave | GO:0051591 | response to cAMP | 2/26 | 0.02 | 16.05 | 5.33 | 6.85E-03 | **3.58E-02** | 1.79E-02 | 2 |
| Deep S-wave | GO:0060021 | roof of mouth development | 2/26 | 0.02 | 15.87 | 5.30 | 7.00E-03 | **3.64E-02** | 1.83E-02 | 2 |
| Deep S-wave | GO:0021954 | central nervous system neuron development | 2/26 | 0.02 | 15.54 | 5.23 | 7.30E-03 | **3.77E-02** | 1.89E-02 | 2 |
| Deep S-wave | GO:0140115 | export across plasma membrane | 2/26 | 0.02 | 15.54 | 5.23 | 7.30E-03 | **3.77E-02** | 1.89E-02 | 2 |
| Deep S-wave | GO:0001942 | hair follicle development | 2/26 | 0.02 | 15.21 | 5.17 | 7.60E-03 | **3.89E-02** | 1.95E-02 | 2 |
| Deep S-wave | GO:0043502 | regulation of muscle adaptation | 2/26 | 0.02 | 15.21 | 5.17 | 7.60E-03 | **3.89E-02** | 1.95E-02 | 2 |
| Deep S-wave | GO:1903532 | positive regulation of secretion by cell | 3/26 | 0.01 | 7.35 | 4.09 | 7.62E-03 | **3.89E-02** | 1.95E-02 | 3 |
| Deep S-wave | GO:0046330 | positive regulation of JNK cascade | 2/26 | 0.02 | 15.06 | 5.14 | 7.75E-03 | **3.93E-02** | 1.97E-02 | 2 |
| Deep S-wave | GO:0048562 | embryonic organ morphogenesis | 3/26 | 0.01 | 7.30 | 4.07 | 7.76E-03 | **3.93E-02** | 1.97E-02 | 3 |
| Deep S-wave | GO:0022404 | molting cycle process | 2/26 | 0.02 | 14.75 | 5.08 | 8.06E-03 | **4.05E-02** | 2.03E-02 | 2 |
| Deep S-wave | GO:0022405 | hair cycle process | 2/26 | 0.02 | 14.75 | 5.08 | 8.06E-03 | **4.05E-02** | 2.03E-02 | 2 |
| Deep S-wave | GO:0010563 | negative regulation of phosphorus metabolic process | 3/26 | 0.01 | 7.16 | 4.02 | 8.19E-03 | **4.08E-02** | 2.05E-02 | 3 |
| Deep S-wave | GO:0045936 | negative regulation of phosphate metabolic process | 3/26 | 0.01 | 7.16 | 4.02 | 8.19E-03 | **4.08E-02** | 2.05E-02 | 3 |
| Deep S-wave | GO:0034446 | substrate adhesion-dependent cell spreading | 2/26 | 0.02 | 14.46 | 5.02 | 8.38E-03 | **4.16E-02** | 2.09E-02 | 2 |
| Deep S-wave | GO:0048534 | hematopoietic or lymphoid organ development | 2/26 | 0.02 | 14.32 | 4.99 | 8.54E-03 | **4.21E-02** | 2.11E-02 | 2 |
| Deep S-wave | GO:0048640 | negative regulation of developmental growth | 2/26 | 0.02 | 14.32 | 4.99 | 8.54E-03 | **4.21E-02** | 2.11E-02 | 2 |
| Deep S-wave | GO:0043279 | response to alkaloid | 2/26 | 0.02 | 14.18 | 4.97 | 8.70E-03 | **4.24E-02** | 2.12E-02 | 2 |
| Deep S-wave | GO:0070167 | regulation of biomineral tissue development | 2/26 | 0.02 | 14.18 | 4.97 | 8.70E-03 | **4.24E-02** | 2.12E-02 | 2 |
| Deep S-wave | GO:0150115 | cell-substrate junction organization | 2/26 | 0.02 | 14.18 | 4.97 | 8.70E-03 | **4.24E-02** | 2.12E-02 | 2 |
| Deep S-wave | GO:1904062 | regulation of monoatomic cation transmembrane transport | 3/26 | 0.01 | 6.89 | 3.92 | 9.10E-03 | **4.42E-02** | 2.21E-02 | 3 |
| Deep S-wave | GO:0046879 | hormone secretion | 3/26 | 0.01 | 6.87 | 3.91 | 9.18E-03 | **4.44E-02** | 2.22E-02 | 3 |
| Deep S-wave | GO:0001938 | positive regulation of endothelial cell proliferation | 2/26 | 0.02 | 13.65 | 4.86 | 9.36E-03 | **4.51E-02** | 2.26E-02 | 2 |
| Deep S-wave | GO:0051047 | positive regulation of secretion | 3/26 | 0.01 | 6.80 | 3.89 | 9.41E-03 | **4.52E-02** | 2.26E-02 | 3 |
| Deep S-wave | GO:0042472 | inner ear morphogenesis | 2/26 | 0.02 | 13.52 | 4.83 | 9.53E-03 | **4.56E-02** | 2.28E-02 | 2 |
| Deep S-wave | GO:0043588 | skin development | 3/26 | 0.01 | 6.76 | 3.87 | 9.57E-03 | **4.56E-02** | 2.29E-02 | 3 |
| Deep S-wave | GO:0006939 | smooth muscle contraction | 2/26 | 0.02 | 13.40 | 4.81 | 9.70E-03 | **4.59E-02** | 2.30E-02 | 2 |
| Deep S-wave | GO:0090100 | positive regulation of transmembrane receptor protein serine/threonine kinase signaling pathway | 2/26 | 0.02 | 13.40 | 4.81 | 9.70E-03 | **4.59E-02** | 2.30E-02 | 2 |
| Deep S-wave | GO:1904951 | positive regulation of establishment of protein localization | 3/26 | 0.01 | 6.70 | 3.85 | 9.82E-03 | **4.63E-02** | 2.32E-02 | 3 |
| Deep S-wave | GO:1901890 | positive regulation of cell junction assembly | 2/26 | 0.02 | 13.28 | 4.78 | 9.87E-03 | **4.64E-02** | 2.32E-02 | 2 |
| Deep S-wave | GO:0009914 | hormone transport | 3/26 | 0.01 | 6.64 | 3.83 | 1.01E-02 | **4.71E-02** | 2.36E-02 | 3 |
| Deep S-wave | GO:0060562 | epithelial tube morphogenesis | 3/26 | 0.01 | 6.62 | 3.82 | 1.01E-02 | **4.73E-02** | 2.37E-02 | 3 |
| Ventricular heterogeneity | GO:0060048 | cardiac muscle contraction | 4/17 | 0.03 | 30.39 | 10.71 | 7.59E-06 | **3.95E-03** | 2.22E-03 | 4 |
| Ventricular heterogeneity | GO:0055008 | cardiac muscle tissue morphogenesis | 3/17 | 0.05 | 55.84 | 12.74 | 1.98E-05 | **3.95E-03** | 2.22E-03 | 3 |
| Ventricular heterogeneity | GO:0006941 | striated muscle contraction | 4/17 | 0.02 | 23.03 | 9.23 | 2.27E-05 | **3.95E-03** | 2.22E-03 | 4 |
| Ventricular heterogeneity | GO:0014706 | striated muscle tissue development | 5/17 | 0.01 | 13.17 | 7.59 | 2.69E-05 | **3.95E-03** | 2.22E-03 | 5 |
| Ventricular heterogeneity | GO:0060537 | muscle tissue development | 5/17 | 0.01 | 12.49 | 7.36 | 3.46E-05 | **3.95E-03** | 2.22E-03 | 5 |
| Ventricular heterogeneity | GO:0060415 | muscle tissue morphogenesis | 3/17 | 0.04 | 45.90 | 11.51 | 3.57E-05 | **3.95E-03** | 2.22E-03 | 3 |
| Ventricular heterogeneity | GO:0099624 | atrial cardiac muscle cell membrane repolarization | 2/17 | 0.18 | 203.06 | 20.07 | 4.13E-05 | **3.95E-03** | 2.22E-03 | 2 |
| Ventricular heterogeneity | GO:0048644 | muscle organ morphogenesis | 3/17 | 0.04 | 41.36 | 10.90 | 4.87E-05 | **3.95E-03** | 2.22E-03 | 3 |
| Ventricular heterogeneity | GO:0021781 | glial cell fate commitment | 2/17 | 0.15 | 171.82 | 18.44 | 5.85E-05 | **3.95E-03** | 2.22E-03 | 2 |
| Ventricular heterogeneity | GO:0048738 | cardiac muscle tissue development | 4/17 | 0.02 | 17.73 | 8.00 | 6.30E-05 | **3.95E-03** | 2.22E-03 | 4 |
| Ventricular heterogeneity | GO:0060047 | heart contraction | 4/17 | 0.02 | 17.66 | 7.98 | 6.39E-05 | **3.95E-03** | 2.22E-03 | 4 |
| Ventricular heterogeneity | GO:0003015 | heart process | 4/17 | 0.02 | 17.05 | 7.83 | 7.32E-05 | **4.14E-03** | 2.33E-03 | 4 |
| Ventricular heterogeneity | GO:0002027 | regulation of heart rate | 3/17 | 0.03 | 31.91 | 9.51 | 1.06E-04 | **5.11E-03** | 2.87E-03 | 3 |
| Ventricular heterogeneity | GO:0072189 | ureter development | 2/17 | 0.11 | 124.09 | 15.64 | 1.14E-04 | **5.11E-03** | 2.87E-03 | 2 |
| Ventricular heterogeneity | GO:0086014 | atrial cardiac muscle cell action potential | 2/17 | 0.11 | 117.56 | 15.22 | 1.28E-04 | **5.11E-03** | 2.87E-03 | 2 |
| Ventricular heterogeneity | GO:0086026 | atrial cardiac muscle cell to AV node cell signaling | 2/17 | 0.11 | 117.56 | 15.22 | 1.28E-04 | **5.11E-03** | 2.87E-03 | 2 |
| Ventricular heterogeneity | GO:0086066 | atrial cardiac muscle cell to AV node cell communication | 2/17 | 0.11 | 117.56 | 15.22 | 1.28E-04 | **5.11E-03** | 2.87E-03 | 2 |
| Ventricular heterogeneity | GO:0070252 | actin-mediated cell contraction | 3/17 | 0.03 | 29.13 | 9.06 | 1.38E-04 | **5.22E-03** | 2.94E-03 | 3 |
| Ventricular heterogeneity | GO:0003231 | cardiac ventricle development | 3/17 | 0.02 | 26.18 | 8.56 | 1.90E-04 | **6.79E-03** | 3.82E-03 | 3 |
| Ventricular heterogeneity | GO:0035994 | response to muscle stretch | 2/17 | 0.08 | 89.35 | 13.23 | 2.24E-04 | **7.23E-03** | 4.07E-03 | 2 |
| Ventricular heterogeneity | GO:0060307 | regulation of ventricular cardiac muscle cell membrane repolarization | 2/17 | 0.08 | 89.35 | 13.23 | 2.24E-04 | **7.23E-03** | 4.07E-03 | 2 |
| Ventricular heterogeneity | GO:0006936 | muscle contraction | 4/17 | 0.01 | 12.48 | 6.56 | 2.44E-04 | **7.30E-03** | 4.11E-03 | 4 |
| Ventricular heterogeneity | GO:0030048 | actin filament-based movement | 3/17 | 0.02 | 23.93 | 8.15 | 2.47E-04 | **7.30E-03** | 4.11E-03 | 3 |
| Ventricular heterogeneity | GO:0007517 | muscle organ development | 4/17 | 0.01 | 12.11 | 6.45 | 2.73E-04 | **7.74E-03** | 4.35E-03 | 4 |
| Ventricular heterogeneity | GO:0099623 | regulation of cardiac muscle cell membrane repolarization | 2/17 | 0.07 | 74.45 | 12.05 | 3.23E-04 | **8.69E-03** | 4.89E-03 | 2 |
| Ventricular heterogeneity | GO:0086019 | cell-cell signaling involved in cardiac conduction | 2/17 | 0.06 | 72.05 | 11.85 | 3.46E-04 | **8.69E-03** | 4.89E-03 | 2 |
| Ventricular heterogeneity | GO:0099625 | ventricular cardiac muscle cell membrane repolarization | 2/17 | 0.06 | 72.05 | 11.85 | 3.46E-04 | **8.69E-03** | 4.89E-03 | 2 |
| Ventricular heterogeneity | GO:0003205 | cardiac chamber development | 3/17 | 0.02 | 19.48 | 7.29 | 4.53E-04 | **1.09E-02** | 6.15E-03 | 3 |
| Ventricular heterogeneity | GO:0086005 | ventricular cardiac muscle cell action potential | 2/17 | 0.06 | 62.05 | 10.98 | 4.67E-04 | **1.09E-02** | 6.15E-03 | 2 |
| Ventricular heterogeneity | GO:1901223 | negative regulation of non-canonical NF-kappaB signal transduction | 2/17 | 0.05 | 57.27 | 10.53 | 5.48E-04 | **1.24E-02** | 6.98E-03 | 2 |
| Ventricular heterogeneity | GO:0086091 | regulation of heart rate by cardiac conduction | 2/17 | 0.05 | 55.84 | 10.39 | 5.77E-04 | **1.26E-02** | 7.11E-03 | 2 |
| Ventricular heterogeneity | GO:0060306 | regulation of membrane repolarization | 2/17 | 0.05 | 53.18 | 10.13 | 6.36E-04 | **1.31E-02** | 7.37E-03 | 2 |
| Ventricular heterogeneity | GO:0099622 | cardiac muscle cell membrane repolarization | 2/17 | 0.05 | 53.18 | 10.13 | 6.36E-04 | **1.31E-02** | 7.37E-03 | 2 |
| Ventricular heterogeneity | GO:0003012 | muscle system process | 4/17 | 0.01 | 9.61 | 5.63 | 6.56E-04 | **1.31E-02** | 7.37E-03 | 4 |
| Ventricular heterogeneity | GO:0055010 | ventricular cardiac muscle tissue morphogenesis | 2/17 | 0.04 | 47.52 | 9.56 | 7.97E-04 | **1.55E-02** | 8.70E-03 | 2 |
| Ventricular heterogeneity | GO:0008016 | regulation of heart contraction | 3/17 | 0.01 | 15.73 | 6.47 | 8.43E-04 | **1.59E-02** | 8.95E-03 | 3 |
| Ventricular heterogeneity | GO:0009612 | response to mechanical stimulus | 3/17 | 0.01 | 15.09 | 6.32 | 9.50E-04 | **1.74E-02** | 9.80E-03 | 3 |
| Ventricular heterogeneity | GO:0045214 | sarcomere organization | 2/17 | 0.04 | 42.95 | 9.07 | 9.75E-04 | **1.74E-02** | 9.80E-03 | 2 |
| Ventricular heterogeneity | GO:0086065 | cell communication involved in cardiac conduction | 2/17 | 0.04 | 39.89 | 8.72 | 1.13E-03 | **1.97E-02** | 1.11E-02 | 2 |
| Ventricular heterogeneity | GO:0050982 | detection of mechanical stimulus | 2/17 | 0.04 | 39.19 | 8.64 | 1.17E-03 | **1.99E-02** | 1.12E-02 | 2 |
| Ventricular heterogeneity | GO:0086009 | membrane repolarization | 2/17 | 0.03 | 38.51 | 8.57 | 1.21E-03 | **2.01E-02** | 1.13E-02 | 2 |
| Ventricular heterogeneity | GO:0086002 | cardiac muscle cell action potential involved in contraction | 2/17 | 0.03 | 36.03 | 8.27 | 1.38E-03 | **2.24E-02** | 1.26E-02 | 2 |
| Ventricular heterogeneity | GO:0003229 | ventricular cardiac muscle tissue development | 2/17 | 0.03 | 35.45 | 8.20 | 1.43E-03 | **2.25E-02** | 1.27E-02 | 2 |
| Ventricular heterogeneity | GO:0010001 | glial cell differentiation | 3/17 | 0.01 | 12.55 | 5.69 | 1.62E-03 | **2.44E-02** | 1.37E-02 | 3 |
| Ventricular heterogeneity | GO:1903522 | regulation of blood circulation | 3/17 | 0.01 | 12.55 | 5.69 | 1.62E-03 | **2.44E-02** | 1.37E-02 | 3 |
| Ventricular heterogeneity | GO:0003007 | heart morphogenesis | 3/17 | 0.01 | 12.23 | 5.60 | 1.74E-03 | **2.57E-02** | 1.45E-02 | 3 |
| Ventricular heterogeneity | GO:0003208 | cardiac ventricle morphogenesis | 2/17 | 0.03 | 31.46 | 7.70 | 1.81E-03 | **2.61E-02** | 1.47E-02 | 2 |
| Ventricular heterogeneity | GO:0014015 | positive regulation of gliogenesis | 2/17 | 0.03 | 30.18 | 7.53 | 1.96E-03 | **2.72E-02** | 1.53E-02 | 2 |
| Ventricular heterogeneity | GO:0060420 | regulation of heart growth | 2/17 | 0.03 | 30.18 | 7.53 | 1.96E-03 | **2.72E-02** | 1.53E-02 | 2 |
| Ventricular heterogeneity | GO:0061448 | connective tissue development | 3/17 | 0.01 | 11.55 | 5.42 | 2.05E-03 | **2.78E-02** | 1.56E-02 | 3 |
| Ventricular heterogeneity | GO:0030239 | myofibril assembly | 2/17 | 0.03 | 29.01 | 7.37 | 2.12E-03 | **2.83E-02** | 1.59E-02 | 2 |
| Ventricular heterogeneity | GO:0045165 | cell fate commitment | 3/17 | 0.01 | 11.28 | 5.35 | 2.19E-03 | **2.86E-02** | 1.61E-02 | 3 |
| Ventricular heterogeneity | GO:0055117 | regulation of cardiac muscle contraction | 2/17 | 0.03 | 28.27 | 7.27 | 2.23E-03 | **2.86E-02** | 1.61E-02 | 2 |
| Ventricular heterogeneity | GO:0086001 | cardiac muscle cell action potential | 2/17 | 0.02 | 26.28 | 6.99 | 2.58E-03 | **3.18E-02** | 1.79E-02 | 2 |
| Ventricular heterogeneity | GO:0086003 | cardiac muscle cell contraction | 2/17 | 0.02 | 26.28 | 6.99 | 2.58E-03 | **3.18E-02** | 1.79E-02 | 2 |
| Ventricular heterogeneity | GO:0007422 | peripheral nervous system development | 2/17 | 0.02 | 25.67 | 6.91 | 2.70E-03 | **3.27E-02** | 1.84E-02 | 2 |
| Ventricular heterogeneity | GO:0055013 | cardiac muscle cell development | 2/17 | 0.02 | 25.38 | 6.86 | 2.76E-03 | **3.29E-02** | 1.85E-02 | 2 |
| Ventricular heterogeneity | GO:0051591 | response to cAMP | 2/17 | 0.02 | 24.55 | 6.74 | 2.95E-03 | **3.45E-02** | 1.94E-02 | 2 |
| Ventricular heterogeneity | GO:0055006 | cardiac cell development | 2/17 | 0.02 | 23.51 | 6.59 | 3.21E-03 | **3.69E-02** | 2.08E-02 | 2 |
| Ventricular heterogeneity | GO:0061337 | cardiac conduction | 2/17 | 0.02 | 23.03 | 6.51 | 3.34E-03 | **3.78E-02** | 2.13E-02 | 2 |
| Ventricular heterogeneity | GO:0060419 | heart growth | 2/17 | 0.02 | 22.34 | 6.40 | 3.55E-03 | **3.91E-02** | 2.20E-02 | 2 |
| Ventricular heterogeneity | GO:0006942 | regulation of striated muscle contraction | 2/17 | 0.02 | 22.12 | 6.37 | 3.62E-03 | **3.91E-02** | 2.20E-02 | 2 |
| Ventricular heterogeneity | GO:0042063 | gliogenesis | 3/17 | 0.01 | 9.44 | 4.80 | 3.63E-03 | **3.91E-02** | 2.20E-02 | 3 |
| Ventricular heterogeneity | GO:0003300 | cardiac muscle hypertrophy | 2/17 | 0.02 | 21.90 | 6.34 | 3.69E-03 | **3.91E-02** | 2.20E-02 | 2 |
| Ventricular heterogeneity | GO:0046620 | regulation of organ growth | 2/17 | 0.02 | 21.69 | 6.30 | 3.76E-03 | **3.93E-02** | 2.21E-02 | 2 |
| Ventricular heterogeneity | GO:0014897 | striated muscle hypertrophy | 2/17 | 0.02 | 21.27 | 6.24 | 3.90E-03 | **4.02E-02** | 2.26E-02 | 2 |
| Ventricular heterogeneity | GO:1901222 | regulation of non-canonical NF-kappaB signal transduction | 2/17 | 0.02 | 21.07 | 6.20 | 3.98E-03 | **4.03E-02** | 2.27E-02 | 2 |
| Ventricular heterogeneity | GO:0014896 | muscle hypertrophy | 2/17 | 0.02 | 20.88 | 6.17 | 4.05E-03 | **4.04E-02** | 2.28E-02 | 2 |
| Ventricular heterogeneity | GO:0014013 | regulation of gliogenesis | 2/17 | 0.02 | 19.94 | 6.02 | 4.43E-03 | **4.36E-02** | 2.45E-02 | 2 |
| Prominent T-wave | GO:0048738 | cardiac muscle tissue development | 14/43 | 0.06 | 24.53 | 17.92 | 2.04E-16 | **3.52E-13** | 2.19E-13 | 14 |
| Prominent T-wave | GO:0014706 | striated muscle tissue development | 15/43 | 0.04 | 15.62 | 14.51 | 1.15E-14 | **9.90E-12** | 6.17E-12 | 15 |
| Prominent T-wave | GO:0060537 | muscle tissue development | 15/43 | 0.03 | 14.82 | 14.08 | 2.49E-14 | **1.43E-11** | 8.91E-12 | 15 |
| Prominent T-wave | GO:0003007 | heart morphogenesis | 12/43 | 0.04 | 19.34 | 14.57 | 6.61E-13 | **2.85E-10** | 1.78E-10 | 12 |
| Prominent T-wave | GO:0006936 | muscle contraction | 11/43 | 0.03 | 13.57 | 11.44 | 3.08E-10 | **8.96E-08** | 5.58E-08 | 11 |
| Prominent T-wave | GO:0003012 | muscle system process | 12/43 | 0.03 | 11.39 | 10.81 | 3.12E-10 | **8.96E-08** | 5.58E-08 | 12 |
| Prominent T-wave | GO:0060048 | cardiac muscle contraction | 8/43 | 0.05 | 24.03 | 13.35 | 1.23E-09 | **3.03E-07** | 1.89E-07 | 8 |
| Prominent T-wave | GO:0007389 | pattern specification process | 11/43 | 0.02 | 10.20 | 9.69 | 6.11E-09 | **1.32E-06** | 8.21E-07 | 11 |
| Prominent T-wave | GO:0006941 | striated muscle contraction | 8/43 | 0.04 | 18.21 | 11.48 | 1.10E-08 | **2.10E-06** | 1.31E-06 | 8 |
| Prominent T-wave | GO:0003002 | regionalization | 10/43 | 0.02 | 10.27 | 9.26 | 3.14E-08 | **5.12E-06** | 3.19E-06 | 10 |
| Prominent T-wave | GO:0009799 | specification of symmetry | 7/43 | 0.05 | 21.03 | 11.61 | 3.69E-08 | **5.12E-06** | 3.19E-06 | 7 |
| Prominent T-wave | GO:0009855 | determination of bilateral symmetry | 7/43 | 0.05 | 21.03 | 11.61 | 3.69E-08 | **5.12E-06** | 3.19E-06 | 7 |
| Prominent T-wave | GO:0035050 | embryonic heart tube development | 6/43 | 0.07 | 30.80 | 13.20 | 3.86E-08 | **5.12E-06** | 3.19E-06 | 6 |
| Prominent T-wave | GO:0033002 | muscle cell proliferation | 8/43 | 0.03 | 14.02 | 9.91 | 8.37E-08 | **9.02E-06** | 5.62E-06 | 8 |
| Prominent T-wave | GO:0060047 | heart contraction | 8/43 | 0.03 | 13.96 | 9.89 | 8.63E-08 | **9.02E-06** | 5.62E-06 | 8 |
| Prominent T-wave | GO:0035051 | cardiocyte differentiation | 7/43 | 0.04 | 18.51 | 10.83 | 8.87E-08 | **9.02E-06** | 5.62E-06 | 7 |
| Prominent T-wave | GO:0090257 | regulation of muscle system process | 8/43 | 0.03 | 13.91 | 9.87 | 8.89E-08 | **9.02E-06** | 5.62E-06 | 8 |
| Prominent T-wave | GO:0006942 | regulation of striated muscle contraction | 6/43 | 0.06 | 26.23 | 12.11 | 1.01E-07 | **9.64E-06** | 6.01E-06 | 6 |
| Prominent T-wave | GO:0003205 | cardiac chamber development | 7/43 | 0.04 | 17.97 | 10.65 | 1.08E-07 | **9.64E-06** | 6.01E-06 | 7 |
| Prominent T-wave | GO:0003015 | heart process | 8/43 | 0.03 | 13.48 | 9.69 | 1.13E-07 | **9.64E-06** | 6.01E-06 | 8 |
| Prominent T-wave | GO:0006937 | regulation of muscle contraction | 7/43 | 0.04 | 17.76 | 10.58 | 1.17E-07 | **9.64E-06** | 6.01E-06 | 7 |
| Prominent T-wave | GO:0070252 | actin-mediated cell contraction | 6/43 | 0.05 | 23.04 | 11.29 | 2.20E-07 | **1.72E-05** | 1.07E-05 | 6 |
| Prominent T-wave | GO:0060038 | cardiac muscle cell proliferation | 5/43 | 0.08 | 36.19 | 13.12 | 2.54E-07 | **1.90E-05** | 1.19E-05 | 5 |
| Prominent T-wave | GO:0001947 | heart looping | 5/43 | 0.08 | 33.45 | 12.58 | 3.78E-07 | **2.72E-05** | 1.69E-05 | 5 |
| Prominent T-wave | GO:0003231 | cardiac ventricle development | 6/43 | 0.05 | 20.70 | 10.65 | 4.15E-07 | **2.86E-05** | 1.78E-05 | 6 |
| Prominent T-wave | GO:0055007 | cardiac muscle cell differentiation | 6/43 | 0.05 | 20.22 | 10.52 | 4.76E-07 | **3.15E-05** | 1.97E-05 | 6 |
| Prominent T-wave | GO:0061371 | determination of heart left/right asymmetry | 5/43 | 0.07 | 31.09 | 12.10 | 5.46E-07 | **3.49E-05** | 2.17E-05 | 5 |
| Prominent T-wave | GO:0003143 | embryonic heart tube morphogenesis | 5/43 | 0.07 | 30.66 | 12.01 | 5.86E-07 | **3.61E-05** | 2.25E-05 | 5 |
| Prominent T-wave | GO:0007368 | determination of left/right symmetry | 6/43 | 0.04 | 19.34 | 10.26 | 6.19E-07 | **3.68E-05** | 2.29E-05 | 6 |
| Prominent T-wave | GO:0030048 | actin filament-based movement | 6/43 | 0.04 | 18.92 | 10.14 | 7.03E-07 | **4.04E-05** | 2.52E-05 | 6 |
| Prominent T-wave | GO:0060972 | left/right pattern formation | 6/43 | 0.04 | 18.40 | 9.98 | 8.30E-07 | **4.51E-05** | 2.81E-05 | 6 |
| Prominent T-wave | GO:0060485 | mesenchyme development | 8/43 | 0.02 | 10.36 | 8.31 | 8.36E-07 | **4.51E-05** | 2.81E-05 | 8 |
| Prominent T-wave | GO:0055117 | regulation of cardiac muscle contraction | 5/43 | 0.06 | 27.95 | 11.43 | 9.33E-07 | **4.88E-05** | 3.04E-05 | 5 |
| Prominent T-wave | GO:0003151 | outflow tract morphogenesis | 5/43 | 0.06 | 26.92 | 11.21 | 1.12E-06 | **5.70E-05** | 3.55E-05 | 5 |
| Prominent T-wave | GO:0086005 | ventricular cardiac muscle cell action potential | 4/43 | 0.11 | 49.06 | 13.75 | 1.27E-06 | **6.27E-05** | 3.91E-05 | 4 |
| Prominent T-wave | GO:0014855 | striated muscle cell proliferation | 5/43 | 0.06 | 25.97 | 10.99 | 1.34E-06 | **6.27E-05** | 3.91E-05 | 5 |
| Prominent T-wave | GO:0086003 | cardiac muscle cell contraction | 5/43 | 0.06 | 25.97 | 10.99 | 1.34E-06 | **6.27E-05** | 3.91E-05 | 5 |
| Prominent T-wave | GO:0048863 | stem cell differentiation | 7/43 | 0.03 | 12.31 | 8.60 | 1.39E-06 | **6.30E-05** | 3.93E-05 | 7 |
| Prominent T-wave | GO:0001570 | vasculogenesis | 5/43 | 0.06 | 25.67 | 10.92 | 1.43E-06 | **6.30E-05** | 3.93E-05 | 5 |
| Prominent T-wave | GO:0055017 | cardiac muscle tissue growth | 5/43 | 0.05 | 24.00 | 10.53 | 1.99E-06 | **8.59E-05** | 5.35E-05 | 5 |
| Prominent T-wave | GO:1903115 | regulation of actin filament-based movement | 4/43 | 0.10 | 43.08 | 12.85 | 2.17E-06 | **9.14E-05** | 5.70E-05 | 4 |
| Prominent T-wave | GO:0061337 | cardiac conduction | 5/43 | 0.05 | 22.76 | 10.24 | 2.59E-06 | **1.06E-04** | 6.63E-05 | 5 |
| Prominent T-wave | GO:0060419 | heart growth | 5/43 | 0.05 | 22.08 | 10.07 | 3.01E-06 | **1.21E-04** | 7.52E-05 | 5 |
| Prominent T-wave | GO:0045165 | cell fate commitment | 7/43 | 0.02 | 10.41 | 7.78 | 4.25E-06 | **1.67E-04** | 1.04E-04 | 7 |
| Prominent T-wave | GO:0060043 | regulation of cardiac muscle cell proliferation | 4/43 | 0.08 | 36.04 | 11.70 | 4.49E-06 | **1.72E-04** | 1.07E-04 | 4 |
| Prominent T-wave | GO:0001708 | cell fate specification | 5/43 | 0.05 | 20.07 | 9.56 | 4.81E-06 | **1.77E-04** | 1.10E-04 | 5 |
| Prominent T-wave | GO:0055012 | ventricular cardiac muscle cell differentiation | 3/43 | 0.20 | 88.31 | 16.12 | 4.83E-06 | **1.77E-04** | 1.10E-04 | 3 |
| Prominent T-wave | GO:0051146 | striated muscle cell differentiation | 7/43 | 0.02 | 9.84 | 7.53 | 6.12E-06 | **2.20E-04** | 1.37E-04 | 7 |
| Prominent T-wave | GO:0008016 | regulation of heart contraction | 6/43 | 0.03 | 12.44 | 8.00 | 8.01E-06 | **2.82E-04** | 1.76E-04 | 6 |

| | | | | | | | | | | |
|---|---|---|---|---|---|---|---|---|---|---|
| Prominent T-wave | GO:0086009 | membrane repolarization | 4/43 | 0.07 | 30.45 | 10.70 | 8.85E-06 | **3.05E-04** | 1.90E-04 | 4 |
| Prominent T-wave | GO:0048008 | platelet-derived growth factor receptor signaling pathway | 4/43 | 0.07 | 29.93 | 10.61 | 9.48E-06 | **3.21E-04** | 2.00E-04 | 4 |
| Prominent T-wave | GO:0055008 | cardiac muscle tissue morphogenesis | 4/43 | 0.07 | 29.44 | 10.51 | 1.01E-05 | **3.36E-04** | 2.10E-04 | 4 |
| Prominent T-wave | GO:0003206 | cardiac chamber morphogenesis | 5/43 | 0.04 | 17.11 | 8.75 | 1.05E-05 | **3.41E-04** | 2.13E-04 | 5 |
| Prominent T-wave | GO:0086002 | cardiac muscle cell action potential involved in contraction | 4/43 | 0.06 | 28.49 | 10.33 | 1.16E-05 | **3.69E-04** | 2.30E-04 | 4 |
| Prominent T-wave | GO:0002009 | morphogenesis of an epithelium | 8/43 | 0.02 | 7.06 | 6.55 | 1.41E-05 | **4.42E-04** | 2.75E-04 | 8 |
| Prominent T-wave | GO:0055021 | regulation of cardiac muscle tissue growth | 4/43 | 0.06 | 25.97 | 9.83 | 1.67E-05 | **5.15E-04** | 3.21E-04 | 4 |
| Prominent T-wave | GO:0007517 | muscle organ development | 7/43 | 0.02 | 8.38 | 6.82 | 1.75E-05 | **5.28E-04** | 3.29E-04 | 7 |
| Prominent T-wave | GO:0048662 | negative regulation of smooth muscle cell proliferation | 4/43 | 0.06 | 25.23 | 9.68 | 1.88E-05 | **5.58E-04** | 3.48E-04 | 4 |
| Prominent T-wave | GO:0060415 | muscle tissue morphogenesis | 4/43 | 0.05 | 24.19 | 9.46 | 2.22E-05 | **6.48E-04** | 4.04E-04 | 4 |
| Prominent T-wave | GO:0060411 | cardiac septum morphogenesis | 4/43 | 0.05 | 23.87 | 9.39 | 2.34E-05 | **6.61E-04** | 4.12E-04 | 4 |
| Prominent T-wave | GO:0060420 | regulation of heart growth | 4/43 | 0.05 | 23.87 | 9.39 | 2.34E-05 | **6.61E-04** | 4.12E-04 | 4 |
| Prominent T-wave | GO:0003148 | outflow tract septum morphogenesis | 3/43 | 0.12 | 50.95 | 12.14 | 2.71E-05 | **7.55E-04** | 4.70E-04 | 3 |
| Prominent T-wave | GO:1903522 | regulation of blood circulation | 6/43 | 0.02 | 9.92 | 7.00 | 2.88E-05 | **7.89E-04** | 4.91E-04 | 6 |
| Prominent T-wave | GO:0014032 | neural crest cell development | 4/43 | 0.05 | 22.08 | 9.00 | 3.18E-05 | **8.58E-04** | 5.34E-04 | 4 |
| Prominent T-wave | GO:0048762 | mesenchymal cell differentiation | 6/43 | 0.02 | 9.67 | 6.89 | 3.33E-05 | **8.74E-04** | 5.44E-04 | 6 |
| Prominent T-wave | GO:0048644 | muscle organ morphogenesis | 4/43 | 0.05 | 21.80 | 8.94 | 3.34E-05 | **8.74E-04** | 5.44E-04 | 4 |
| Prominent T-wave | GO:0150146 | cell junction disassembly | 3/43 | 0.11 | 47.31 | 11.68 | 3.41E-05 | **8.77E-04** | 5.47E-04 | 3 |
| Prominent T-wave | GO:0030900 | forebrain development | 7/43 | 0.02 | 7.43 | 6.32 | 3.76E-05 | **9.53E-04** | 5.94E-04 | 7 |
| Prominent T-wave | GO:0086001 | cardiac muscle cell action potential | 4/43 | 0.05 | 20.78 | 8.71 | 4.04E-05 | **1.01E-03** | 6.29E-04 | 4 |
| Prominent T-wave | GO:0030509 | BMP signaling pathway | 5/43 | 0.03 | 12.84 | 7.43 | 4.19E-05 | **1.03E-03** | 6.41E-04 | 5 |
| Prominent T-wave | GO:0048864 | stem cell development | 4/43 | 0.05 | 20.54 | 8.65 | 4.23E-05 | **1.03E-03** | 6.41E-04 | 4 |
| Prominent T-wave | GO:0055013 | cardiac muscle cell development | 4/43 | 0.05 | 20.07 | 8.54 | 4.63E-05 | **1.10E-03** | 6.85E-04 | 4 |
| Prominent T-wave | GO:0099625 | ventricular cardiac muscle cell membrane repolarization | 3/43 | 0.10 | 42.73 | 11.08 | 4.65E-05 | **1.10E-03** | 6.85E-04 | 3 |
| Prominent T-wave | GO:0042692 | muscle cell differentiation | 7/43 | 0.02 | 7.15 | 6.16 | 4.77E-05 | **1.11E-03** | 6.89E-04 | 7 |
| Prominent T-wave | GO:0055002 | striated muscle cell development | 5/43 | 0.03 | 12.47 | 7.31 | 4.81E-05 | **1.11E-03** | 6.89E-04 | 5 |
| Prominent T-wave | GO:0060045 | positive regulation of cardiac muscle cell proliferation | 3/43 | 0.09 | 41.39 | 10.90 | 5.13E-05 | **1.15E-03** | 7.16E-04 | 3 |
| Prominent T-wave | GO:0086011 | membrane repolarization during action potential | 3/43 | 0.09 | 41.39 | 10.90 | 5.13E-05 | **1.15E-03** | 7.16E-04 | 3 |
| Prominent T-wave | GO:0035265 | organ growth | 5/43 | 0.03 | 12.20 | 7.21 | 5.35E-05 | **1.18E-03** | 7.37E-04 | 5 |
| Prominent T-wave | GO:1905207 | regulation of cardiocyte differentiation | 3/43 | 0.09 | 40.14 | 10.72 | 5.63E-05 | **1.22E-03** | 7.58E-04 | 3 |
| Prominent T-wave | GO:0014033 | neural crest cell differentiation | 4/43 | 0.04 | 18.99 | 8.29 | 5.75E-05 | **1.22E-03** | 7.58E-04 | 4 |
| Prominent T-wave | GO:0071772 | response to BMP | 5/43 | 0.03 | 12.00 | 7.14 | 5.78E-05 | **1.22E-03** | 7.58E-04 | 5 |
| Prominent T-wave | GO:0071773 | cellular response to BMP stimulus | 5/43 | 0.03 | 12.00 | 7.14 | 5.78E-05 | **1.22E-03** | 7.58E-04 | 5 |
| Prominent T-wave | GO:0048732 | gland development | 7/43 | 0.02 | 6.87 | 6.00 | 6.18E-05 | **1.28E-03** | 8.00E-04 | 7 |
| Prominent T-wave | GO:0055006 | cardiac cell development | 4/43 | 0.04 | 18.59 | 8.19 | 6.25E-05 | **1.28E-03** | 8.00E-04 | 4 |
| Prominent T-wave | GO:0048736 | appendage development | 5/43 | 0.03 | 11.68 | 7.03 | 6.57E-05 | **1.32E-03** | 8.20E-04 | 5 |
| Prominent T-wave | GO:0060173 | limb development | 5/43 | 0.03 | 11.68 | 7.03 | 6.57E-05 | **1.32E-03** | 8.20E-04 | 5 |
| Prominent T-wave | GO:0086004 | regulation of cardiac muscle cell contraction | 3/43 | 0.09 | 37.85 | 10.39 | 6.73E-05 | **1.34E-03** | 8.32E-04 | 3 |
| Prominent T-wave | GO:0048568 | embryonic organ development | 7/43 | 0.02 | 6.75 | 5.93 | 6.90E-05 | **1.35E-03** | 8.43E-04 | 7 |
| Prominent T-wave | GO:0051100 | negative regulation of binding | 4/43 | 0.04 | 17.49 | 7.91 | 7.94E-05 | **1.53E-03** | 9.52E-04 | 4 |
| Prominent T-wave | GO:0003161 | cardiac conduction system development | 3/43 | 0.08 | 35.80 | 10.09 | 7.97E-05 | **1.53E-03** | 9.52E-04 | 3 |
| Prominent T-wave | GO:0046620 | regulation of organ growth | 4/43 | 0.04 | 17.15 | 7.83 | 8.57E-05 | **1.60E-03** | 9.98E-04 | 4 |
| Prominent T-wave | GO:0048638 | regulation of developmental growth | 6/43 | 0.02 | 8.15 | 6.20 | 8.59E-05 | **1.60E-03** | 9.98E-04 | 6 |
| Prominent T-wave | GO:0055023 | positive regulation of cardiac muscle tissue growth | 3/43 | 0.08 | 34.86 | 9.95 | 8.64E-05 | **1.60E-03** | 9.98E-04 | 3 |
| Prominent T-wave | GO:0002027 | regulation of heart rate | 4/43 | 0.04 | 16.82 | 7.74 | 9.23E-05 | **1.69E-03** | 1.06E-03 | 4 |
| Prominent T-wave | GO:0060562 | epithelial tube morphogenesis | 6/43 | 0.02 | 8.00 | 6.12 | 9.50E-05 | **1.72E-03** | 1.07E-03 | 6 |
| Prominent T-wave | GO:0055001 | muscle cell development | 5/43 | 0.02 | 10.77 | 6.70 | 9.64E-05 | **1.73E-03** | 1.08E-03 | 5 |
| Prominent T-wave | GO:0086091 | regulation of heart rate by cardiac conduction | 3/43 | 0.08 | 33.12 | 9.69 | 1.01E-04 | **1.79E-03** | 1.12E-03 | 3 |
| Prominent T-wave | GO:0003279 | cardiac septum development | 4/43 | 0.04 | 15.91 | 7.51 | 1.15E-04 | **1.98E-03** | 1.23E-03 | 4 |
| Prominent T-wave | GO:0051154 | negative regulation of striated muscle cell differentiation | 3/43 | 0.07 | 31.54 | 9.44 | 1.17E-04 | **1.98E-03** | 1.23E-03 | 3 |
| Prominent T-wave | GO:0060306 | regulation of membrane repolarization | 3/43 | 0.07 | 31.54 | 9.44 | 1.17E-04 | **1.98E-03** | 1.23E-03 | 3 |
| Prominent T-wave | GO:0060421 | positive regulation of heart growth | 3/43 | 0.07 | 31.54 | 9.44 | 1.17E-04 | **1.98E-03** | 1.23E-03 | 3 |
| Prominent T-wave | GO:0099622 | cardiac muscle cell membrane repolarization | 3/43 | 0.07 | 31.54 | 9.44 | 1.17E-04 | **1.98E-03** | 1.23E-03 | 3 |
| Prominent T-wave | GO:0032570 | response to progesterone | 3/43 | 0.07 | 30.10 | 9.21 | 1.34E-04 | **2.25E-03** | 1.40E-03 | 3 |
| Prominent T-wave | GO:0030510 | regulation of BMP signaling pathway | 4/43 | 0.03 | 14.24 | 7.05 | 1.76E-04 | **2.91E-03** | 1.82E-03 | 4 |
| Prominent T-wave | GO:0090287 | regulation of cellular response to growth factor stimulus | 6/43 | 0.02 | 6.95 | 5.59 | 2.04E-04 | **3.34E-03** | 2.08E-03 | 6 |
| Prominent T-wave | GO:0001667 | ameboidal-type cell migration | 5/43 | 0.02 | 9.16 | 6.07 | 2.05E-04 | **3.34E-03** | 2.08E-03 | 5 |
| Prominent T-wave | GO:0030522 | intracellular receptor signaling pathway | 6/43 | 0.02 | 6.90 | 5.56 | 2.13E-04 | **3.44E-03** | 2.14E-03 | 6 |
| Prominent T-wave | GO:0003197 | endocardial cushion development | 3/43 | 0.06 | 25.47 | 8.42 | 2.21E-04 | **3.53E-03** | 2.20E-03 | 3 |
| Prominent T-wave | GO:0055015 | ventricular cardiac muscle cell development | 2/43 | 0.20 | 88.31 | 13.16 | 2.23E-04 | **3.53E-03** | 2.20E-03 | 2 |
| Prominent T-wave | GO:0046622 | positive regulation of organ growth | 3/43 | 0.06 | 24.53 | 8.25 | 2.48E-04 | **3.86E-03** | 2.40E-03 | 3 |
| Prominent T-wave | GO:0032970 | regulation of actin filament-based process | 6/43 | 0.02 | 6.71 | 5.46 | 2.48E-04 | **3.86E-03** | 2.40E-03 | 6 |
| Prominent T-wave | GO:0141091 | transforming growth factor beta receptor superfamily signaling pathway | 6/43 | 0.02 | 6.67 | 5.44 | 2.55E-04 | **3.93E-03** | 2.45E-03 | 6 |
| Prominent T-wave | GO:0060920 | cardiac pacemaker cell differentiation | 2/43 | 0.18 | 80.28 | 12.53 | 2.72E-04 | **4.12E-03** | 2.56E-03 | 2 |
| Prominent T-wave | GO:0098903 | regulation of membrane repolarization during action potential | 2/43 | 0.18 | 80.28 | 12.53 | 2.72E-04 | **4.12E-03** | 2.56E-03 | 2 |
| Prominent T-wave | GO:0007498 | mesoderm development | 4/43 | 0.03 | 12.62 | 6.57 | 2.80E-04 | **4.12E-03** | 2.57E-03 | 4 |
| Prominent T-wave | GO:0010927 | cellular component assembly involved in morphogenesis | 4/43 | 0.03 | 12.62 | 6.57 | 2.80E-04 | **4.12E-03** | 2.57E-03 | 4 |
| Prominent T-wave | GO:0032989 | cellular anatomical entity morphogenesis | 4/43 | 0.03 | 12.62 | 6.57 | 2.80E-04 | **4.12E-03** | 2.57E-03 | 4 |
| Prominent T-wave | GO:0001755 | neural crest cell migration | 3/43 | 0.05 | 23.24 | 8.01 | 2.91E-04 | **4.25E-03** | 2.65E-03 | 3 |
| Prominent T-wave | GO:0090497 | mesenchymal cell migration | 3/43 | 0.05 | 22.45 | 7.86 | 3.22E-04 | **4.65E-03** | 2.90E-03 | 3 |
| Prominent T-wave | GO:0003207 | cardiac chamber formation | 2/43 | 0.17 | 73.59 | 11.98 | 3.26E-04 | **4.65E-03** | 2.90E-03 | 2 |
| Prominent T-wave | GO:0048548 | regulation of pinocytosis | 2/43 | 0.17 | 73.59 | 11.98 | 3.26E-04 | **4.65E-03** | 2.90E-03 | 2 |
| Prominent T-wave | GO:0098900 | regulation of action potential | 3/43 | 0.05 | 21.71 | 7.72 | 3.55E-04 | **5.02E-03** | 3.13E-03 | 3 |
| Prominent T-wave | GO:0007178 | cell surface receptor protein serine/threonine kinase signaling pathway | 6/43 | 0.01 | 6.23 | 5.20 | 3.67E-04 | **5.10E-03** | 3.18E-03 | 6 |
| Prominent T-wave | GO:0140694 | non-membrane-bounded organelle assembly | 6/43 | 0.01 | 6.23 | 5.20 | 3.67E-04 | **5.10E-03** | 3.18E-03 | 6 |
| Prominent T-wave | GO:0035107 | appendage morphogenesis | 4/43 | 0.03 | 11.70 | 6.29 | 3.73E-04 | **5.10E-03** | 3.18E-03 | 4 |
| Prominent T-wave | GO:0035108 | limb morphogenesis | 4/43 | 0.03 | 11.70 | 6.29 | 3.73E-04 | **5.10E-03** | 3.18E-03 | 4 |
| Prominent T-wave | GO:0010642 | negative regulation of platelet-derived growth factor receptor signaling pathway | 2/43 | 0.15 | 67.93 | 11.50 | 3.85E-04 | **5.14E-03** | 3.20E-03 | 2 |
| Prominent T-wave | GO:0036302 | atrioventricular canal development | 2/43 | 0.15 | 67.93 | 11.50 | 3.85E-04 | **5.14E-03** | 3.20E-03 | 2 |
| Prominent T-wave | GO:0097475 | motor neuron migration | 2/43 | 0.15 | 67.93 | 11.50 | 3.85E-04 | **5.14E-03** | 3.20E-03 | 2 |
| Prominent T-wave | GO:0003229 | ventricular cardiac muscle tissue development | 3/43 | 0.05 | 21.03 | 7.59 | 3.91E-04 | **5.19E-03** | 3.23E-03 | 3 |
| Prominent T-wave | GO:0032091 | negative regulation of protein binding | 3/43 | 0.05 | 20.70 | 7.52 | 4.09E-04 | **5.39E-03** | 3.36E-03 | 3 |
| Prominent T-wave | GO:0060911 | cardiac cell fate commitment | 2/43 | 0.14 | 63.08 | 11.07 | 4.48E-04 | **5.86E-03** | 3.65E-03 | 2 |
| Prominent T-wave | GO:0060413 | atrial septum morphogenesis | 2/43 | 0.13 | 58.87 | 10.68 | 5.16E-04 | **6.65E-03** | 4.14E-03 | 2 |
| Prominent T-wave | GO:0071696 | ectodermal placode development | 2/43 | 0.13 | 58.87 | 10.68 | 5.16E-04 | **6.65E-03** | 4.14E-03 | 2 |
| Prominent T-wave | GO:0003208 | cardiac ventricle morphogenesis | 3/43 | 0.04 | 18.66 | 7.10 | 5.56E-04 | **7.10E-03** | 4.42E-03 | 3 |
| Prominent T-wave | GO:0048562 | embryonic organ morphogenesis | 5/43 | 0.02 | 7.36 | 5.29 | 5.61E-04 | **7.11E-03** | 4.43E-03 | 5 |
| Prominent T-wave | GO:0051148 | negative regulation of muscle cell differentiation | 3/43 | 0.04 | 18.40 | 7.05 | 5.79E-04 | **7.29E-03** | 4.54E-03 | 3 |
| Prominent T-wave | GO:0010832 | negative regulation of myotube differentiation | 2/43 | 0.13 | 55.19 | 10.33 | 5.89E-04 | **7.31E-03** | 4.56E-03 | 2 |
| Prominent T-wave | GO:0060841 | venous blood vessel development | 2/43 | 0.13 | 55.19 | 10.33 | 5.89E-04 | **7.31E-03** | 4.56E-03 | 2 |
| Prominent T-wave | GO:0048639 | positive regulation of developmental growth | 4/43 | 0.02 | 10.33 | 5.84 | 5.96E-04 | **7.35E-03** | 4.58E-03 | 4 |
| Prominent T-wave | GO:0030514 | negative regulation of BMP signaling pathway | 3/43 | 0.04 | 17.90 | 6.94 | 6.27E-04 | **7.67E-03** | 4.78E-03 | 3 |
| Prominent T-wave | GO:0048660 | regulation of smooth muscle cell proliferation | 4/43 | 0.02 | 10.15 | 5.78 | 6.36E-04 | **7.73E-03** | 4.82E-03 | 4 |
| Prominent T-wave | GO:0003170 | heart valve development | 3/43 | 0.04 | 17.66 | 6.89 | 6.52E-04 | **7.87E-03** | 4.90E-03 | 3 |
| Prominent T-wave | GO:0032488 | Cdc42 protein signal transduction | 2/43 | 0.12 | 51.95 | 10.01 | 6.67E-04 | **7.93E-03** | 4.94E-03 | 2 |
| Prominent T-wave | GO:0042693 | muscle cell fate commitment | 2/43 | 0.12 | 51.95 | 10.01 | 6.67E-04 | **7.93E-03** | 4.94E-03 | 2 |
| Prominent T-wave | GO:0001508 | action potential | 4/43 | 0.02 | 9.98 | 5.72 | 6.78E-04 | **8.02E-03** | 4.99E-03 | 4 |
| Prominent T-wave | GO:0048659 | smooth muscle cell proliferation | 4/43 | 0.02 | 9.92 | 5.70 | 6.93E-04 | **8.13E-03** | 5.07E-03 | 4 |
| Prominent T-wave | GO:0009880 | embryonic pattern specification | 3/43 | 0.04 | 17.20 | 6.79 | 7.04E-04 | **8.15E-03** | 5.08E-03 | 3 |
| Prominent T-wave | GO:0030239 | myofibril assembly | 3/43 | 0.04 | 17.20 | 6.79 | 7.04E-04 | **8.15E-03** | 5.08E-03 | 3 |
| Prominent T-wave | GO:0050673 | epithelial cell proliferation | 6/43 | 0.01 | 5.50 | 4.76 | 7.13E-04 | **8.18E-03** | 5.10E-03 | 6 |
| Prominent T-wave | GO:0046777 | protein autophosphorylation | 4/43 | 0.02 | 9.81 | 5.66 | 7.22E-04 | **8.18E-03** | 5.10E-03 | 4 |
| Prominent T-wave | GO:0141193 | nuclear receptor-mediated signaling pathway | 4/43 | 0.02 | 9.81 | 5.66 | 7.22E-04 | **8.18E-03** | 5.10E-03 | 4 |
| Prominent T-wave | GO:0048332 | mesoderm morphogenesis | 3/43 | 0.04 | 16.98 | 6.74 | 7.31E-04 | **8.18E-03** | 5.10E-03 | 3 |
| Prominent T-wave | GO:0010002 | cardioblast differentiation | 2/43 | 0.11 | 49.06 | 9.72 | 7.49E-04 | **8.18E-03** | 5.10E-03 | 2 |
| Prominent T-wave | GO:0045475 | locomotor rhythm | 2/43 | 0.11 | 49.06 | 9.72 | 7.49E-04 | **8.18E-03** | 5.10E-03 | 2 |
| Prominent T-wave | GO:0072189 | ureter development | 2/43 | 0.11 | 49.06 | 9.72 | 7.49E-04 | **8.18E-03** | 5.10E-03 | 2 |
| Prominent T-wave | GO:0098915 | membrane repolarization during ventricular cardiac muscle cell action potential | 2/43 | 0.11 | 49.06 | 9.72 | 7.49E-04 | **8.18E-03** | 5.10E-03 | 2 |
| Prominent T-wave | GO:1905209 | positive regulation of cardiocyte differentiation | 2/43 | 0.11 | 49.06 | 9.72 | 7.49E-04 | **8.18E-03** | 5.10E-03 | 2 |
| Prominent T-wave | GO:0090092 | regulation of transmembrane receptor protein serine/threonine kinase signaling pathway | 5/43 | 0.02 | 6.77 | 5.01 | 8.16E-04 | **8.80E-03** | 5.48E-03 | 5 |
| Prominent T-wave | GO:0021536 | diencephalon development | 3/43 | 0.04 | 16.35 | 6.60 | 8.16E-04 | **8.80E-03** | 5.48E-03 | 3 |
| Prominent T-wave | GO:0055003 | cardiac myofibril assembly | 2/43 | 0.11 | 46.48 | 9.45 | 8.36E-04 | **8.85E-03** | 5.51E-03 | 2 |
| Prominent T-wave | GO:0061323 | cell proliferation involved in heart morphogenesis | 2/43 | 0.11 | 46.48 | 9.45 | 8.36E-04 | **8.85E-03** | 5.51E-03 | 2 |
| Prominent T-wave | GO:2000136 | regulation of cell proliferation involved in heart morphogenesis | 2/43 | 0.11 | 46.48 | 9.45 | 8.36E-04 | **8.85E-03** | 5.51E-03 | 2 |
| Prominent T-wave | GO:0072001 | renal system development | 5/43 | 0.02 | 6.65 | 4.95 | 8.85E-04 | **9.31E-03** | 5.80E-03 | 5 |
| Prominent T-wave | GO:0003215 | cardiac right ventricle morphogenesis | 2/43 | 0.10 | 44.15 | 9.20 | 9.28E-04 | **9.58E-03** | 5.97E-03 | 2 |
| Prominent T-wave | GO:0055093 | response to hyperoxia | 2/43 | 0.10 | 44.15 | 9.20 | 9.28E-04 | **9.58E-03** | 5.97E-03 | 2 |
| Prominent T-wave | GO:0060353 | regulation of cell adhesion molecule production | 2/43 | 0.10 | 44.15 | 9.20 | 9.28E-04 | **9.58E-03** | 5.97E-03 | 2 |
| Prominent T-wave | GO:0048545 | response to steroid hormone | 5/43 | 0.01 | 6.49 | 4.87 | 9.85E-04 | **1.01E-02** | 6.30E-03 | 5 |
| Prominent T-wave | GO:0000079 | regulation of cyclin-dependent protein serine/threonine kinase activity | 3/43 | 0.03 | 15.23 | 6.34 | 1.00E-03 | **1.02E-02** | 6.35E-03 | 3 |
| Prominent T-wave | GO:0007492 | endoderm development | 3/43 | 0.03 | 15.23 | 6.34 | 1.00E-03 | **1.02E-02** | 6.35E-03 | 3 |
| Prominent T-wave | GO:0033137 | negative regulation of peptidyl-serine phosphorylation | 2/43 | 0.10 | 42.05 | 8.97 | 1.02E-03 | **1.03E-02** | 6.40E-03 | 2 |
| Prominent T-wave | GO:0060973 | cell migration involved in heart development | 2/43 | 0.10 | 42.05 | 8.97 | 1.02E-03 | **1.03E-02** | 6.40E-03 | 2 |
| Prominent T-wave | GO:0048145 | regulation of fibroblast proliferation | 3/43 | 0.03 | 14.72 | 6.21 | 1.11E-03 | **1.09E-02** | 6.82E-03 | 3 |
| Prominent T-wave | GO:1904029 | regulation of cyclin-dependent protein kinase activity | 3/43 | 0.03 | 14.72 | 6.21 | 1.11E-03 | **1.09E-02** | 6.82E-03 | 3 |
| Prominent T-wave | GO:0003228 | atrial cardiac muscle tissue development | 2/43 | 0.09 | 40.14 | 8.75 | 1.12E-03 | **1.09E-02** | 6.82E-03 | 2 |
| Prominent T-wave | GO:0006907 | pinocytosis | 2/43 | 0.09 | 40.14 | 8.75 | 1.12E-03 | **1.09E-02** | 6.82E-03 | 2 |
| Prominent T-wave | GO:2000725 | regulation of cardiac muscle cell differentiation | 2/43 | 0.09 | 40.14 | 8.75 | 1.12E-03 | **1.09E-02** | 6.82E-03 | 2 |
| Prominent T-wave | GO:0021953 | central nervous system neuron differentiation | 4/43 | 0.02 | 8.70 | 5.26 | 1.13E-03 | **1.09E-02** | 6.82E-03 | 4 |
| Prominent T-wave | GO:0018108 | peptidyl-tyrosine phosphorylation | 4/43 | 0.02 | 8.66 | 5.24 | 1.15E-03 | **1.11E-02** | 6.91E-03 | 4 |
| Prominent T-wave | GO:0090101 | negative regulation of transmembrane receptor protein serine/threonine kinase signaling pathway | 4/43 | 0.02 | 8.62 | 5.22 | 1.17E-03 | **1.12E-02** | 7.00E-03 | 4 |
| Prominent T-wave | GO:0007623 | circadian rhythm | 4/43 | 0.02 | 8.57 | 5.21 | 1.19E-03 | **1.13E-02** | 7.04E-03 | 4 |
| Prominent T-wave | GO:0018212 | peptidyl-tyrosine modification | 4/43 | 0.02 | 8.57 | 5.21 | 1.19E-03 | **1.13E-02** | 7.04E-03 | 4 |
| Prominent T-wave | GO:0014910 | regulation of smooth muscle cell migration | 3/43 | 0.03 | 14.24 | 6.10 | 1.22E-03 | **1.15E-02** | 7.15E-03 | 3 |
| Prominent T-wave | GO:0003283 | atrial septum development | 2/43 | 0.09 | 38.39 | 8.55 | 1.23E-03 | **1.15E-02** | 7.15E-03 | 2 |
| Prominent T-wave | GO:0060352 | cell adhesion molecule production | 2/43 | 0.09 | 38.39 | 8.55 | 1.23E-03 | **1.15E-02** | 7.15E-03 | 2 |
| Prominent T-wave | GO:0070482 | response to oxygen levels | 5/43 | 0.01 | 6.17 | 4.70 | 1.24E-03 | **1.15E-02** | 7.16E-03 | 5 |
| Prominent T-wave | GO:0007589 | body fluid secretion | 3/43 | 0.03 | 13.94 | 6.03 | 1.30E-03 | **1.20E-02** | 7.45E-03 | 3 |
| Prominent T-wave | GO:0010640 | regulation of platelet-derived growth factor receptor signaling pathway | 2/43 | 0.08 | 36.79 | 8.36 | 1.34E-03 | **1.23E-02** | 7.66E-03 | 2 |
| Prominent T-wave | GO:0051153 | regulation of striated muscle cell differentiation | 3/43 | 0.03 | 13.66 | 5.95 | 1.38E-03 | **1.26E-02** | 7.82E-03 | 3 |
| Prominent T-wave | GO:0031032 | actomyosin structure organization | 4/43 | 0.02 | 8.18 | 5.05 | 1.42E-03 | **1.29E-02** | 8.03E-03 | 4 |
| Prominent T-wave | GO:0007350 | blastoderm segmentation | 2/43 | 0.08 | 35.32 | 8.18 | 1.45E-03 | **1.30E-02** | 8.10E-03 | 2 |
| Prominent T-wave | GO:0060307 | regulation of ventricular cardiac muscle cell membrane repolarization | 2/43 | 0.08 | 35.32 | 8.18 | 1.45E-03 | **1.30E-02** | 8.10E-03 | 2 |
| Prominent T-wave | GO:1904030 | negative regulation of cyclin-dependent protein kinase activity | 2/43 | 0.08 | 35.32 | 8.18 | 1.45E-03 | **1.30E-02** | 8.10E-03 | 2 |
| Prominent T-wave | GO:0051098 | regulation of binding | 4/43 | 0.02 | 8.06 | 5.01 | 1.49E-03 | **1.33E-02** | 8.28E-03 | 4 |
| Prominent T-wave | GO:0014909 | smooth muscle cell migration | 3/43 | 0.03 | 13.25 | 5.85 | 1.50E-03 | **1.33E-02** | 8.28E-03 | 3 |
| Prominent T-wave | GO:0009952 | anterior/posterior pattern specification | 4/43 | 0.02 | 8.03 | 5.00 | 1.52E-03 | **1.34E-02** | 8.33E-03 | 4 |
| Prominent T-wave | GO:0002026 | regulation of the force of heart contraction | 2/43 | 0.08 | 33.96 | 8.01 | 1.57E-03 | **1.37E-02** | 8.54E-03 | 2 |
| Prominent T-wave | GO:0046716 | muscle cell cellular homeostasis | 2/43 | 0.08 | 33.96 | 8.01 | 1.57E-03 | **1.37E-02** | 8.54E-03 | 2 |
| Prominent T-wave | GO:0035282 | segmentation | 3/43 | 0.03 | 12.99 | 5.78 | 1.59E-03 | **1.38E-02** | 8.58E-03 | 3 |
| Prominent T-wave | GO:0009755 | hormone-mediated signaling pathway | 4/43 | 0.02 | 7.92 | 4.95 | 1.60E-03 | **1.38E-02** | 8.58E-03 | 4 |
| Prominent T-wave | GO:1901654 | response to ketone | 4/43 | 0.02 | 7.88 | 4.94 | 1.62E-03 | **1.39E-02** | 8.68E-03 | 4 |
| Prominent T-wave | GO:0032409 | regulation of transporter activity | 4/43 | 0.02 | 7.85 | 4.92 | 1.65E-03 | **1.41E-02** | 8.78E-03 | 4 |
| Prominent T-wave | GO:0010875 | positive regulation of cholesterol efflux | 2/43 | 0.07 | 32.71 | 7.85 | 1.70E-03 | **1.43E-02** | 8.94E-03 | 2 |
| Prominent T-wave | GO:0036296 | response to increased oxygen levels | 2/43 | 0.07 | 32.71 | 7.85 | 1.70E-03 | **1.43E-02** | 8.94E-03 | 2 |
| Prominent T-wave | GO:0003209 | cardiac atrium morphogenesis | 2/43 | 0.07 | 31.54 | 7.70 | 1.82E-03 | **1.52E-02** | 9.47E-03 | 2 |
| Prominent T-wave | GO:0003272 | endocardial cushion formation | 2/43 | 0.07 | 31.54 | 7.70 | 1.82E-03 | **1.52E-02** | 9.47E-03 | 2 |
| Prominent T-wave | GO:0086013 | membrane repolarization during cardiac muscle cell action potential | 2/43 | 0.07 | 31.54 | 7.70 | 1.82E-03 | **1.52E-02** | 9.47E-03 | 2 |
| Prominent T-wave | GO:0019217 | regulation of fatty acid metabolic process | 3/43 | 0.03 | 12.26 | 5.59 | 1.87E-03 | **1.55E-02** | 9.67E-03 | 3 |
| Prominent T-wave | GO:0006939 | smooth muscle contraction | 3/43 | 0.03 | 12.15 | 5.56 | 1.92E-03 | **1.58E-02** | 9.84E-03 | 3 |
| Prominent T-wave | GO:0048144 | fibroblast proliferation | 3/43 | 0.03 | 12.15 | 5.56 | 1.92E-03 | **1.58E-02** | 9.84E-03 | 3 |
| Prominent T-wave | GO:0001933 | negative regulation of protein phosphorylation | 4/43 | 0.02 | 7.48 | 4.78 | 1.96E-03 | **1.61E-02** | 1.00E-02 | 4 |
| Prominent T-wave | GO:0090398 | cellular senescence | 3/43 | 0.03 | 12.04 | 5.53 | 1.97E-03 | **1.61E-02** | 1.00E-02 | 3 |
| Prominent T-wave | GO:0099623 | regulation of cardiac muscle cell membrane repolarization | 2/43 | 0.07 | 29.44 | 7.43 | 2.09E-03 | **1.70E-02** | 1.06E-02 | 2 |
| Prominent T-wave | GO:0050678 | regulation of epithelial cell proliferation | 5/43 | 0.01 | 5.44 | 4.31 | 2.15E-03 | **1.74E-02** | 1.08E-02 | 5 |
| Prominent T-wave | GO:0014812 | muscle cell migration | 3/43 | 0.03 | 11.62 | 5.42 | 2.18E-03 | **1.75E-02** | 1.09E-02 | 3 |
| Prominent T-wave | GO:0150117 | positive regulation of cell-substrate junction organization | 2/43 | 0.06 | 28.49 | 7.30 | 2.23E-03 | **1.78E-02** | 1.11E-02 | 2 |
| Prominent T-wave | GO:0043393 | regulation of protein binding | 3/43 | 0.03 | 11.42 | 5.36 | 2.30E-03 | **1.82E-02** | 1.14E-02 | 3 |
| Prominent T-wave | GO:0035115 | embryonic forelimb morphogenesis | 2/43 | 0.06 | 26.76 | 7.06 | 2.53E-03 | **2.00E-02** | 1.25E-02 | 2 |
| Prominent T-wave | GO:0042326 | negative regulation of phosphorylation | 4/43 | 0.02 | 6.90 | 4.53 | 2.64E-03 | **2.08E-02** | 1.29E-02 | 4 |
| Prominent T-wave | GO:0030326 | embryonic limb morphogenesis | 3/43 | 0.02 | 10.77 | 5.18 | 2.71E-03 | **2.12E-02** | 1.32E-02 | 3 |
| Prominent T-wave | GO:0035113 | embryonic appendage morphogenesis | 3/43 | 0.02 | 10.77 | 5.18 | 2.71E-03 | **2.12E-02** | 1.32E-02 | 3 |
| Prominent T-wave | GO:0045927 | positive regulation of growth | 4/43 | 0.02 | 6.82 | 4.49 | 2.75E-03 | **2.14E-02** | 1.33E-02 | 4 |
| Prominent T-wave | GO:0007260 | tyrosine phosphorylation of STAT protein | 2/43 | 0.06 | 25.23 | 6.84 | 2.84E-03 | **2.18E-02** | 1.36E-02 | 2 |
| Prominent T-wave | GO:0048384 | retinoic acid receptor signaling pathway | 2/43 | 0.06 | 25.23 | 6.84 | 2.84E-03 | **2.18E-02** | 1.36E-02 | 2 |
| Prominent T-wave | GO:0060914 | heart formation | 2/43 | 0.06 | 25.23 | 6.84 | 2.84E-03 | **2.18E-02** | 1.36E-02 | 2 |
| Prominent T-wave | GO:0022612 | gland morphogenesis | 3/43 | 0.02 | 10.43 | 5.08 | 2.97E-03 | **2.24E-02** | 1.40E-02 | 3 |
| Prominent T-wave | GO:0001569 | branching involved in blood vessel morphogenesis | 2/43 | 0.06 | 24.53 | 6.73 | 3.01E-03 | **2.24E-02** | 1.40E-02 | 2 |
| Prominent T-wave | GO:0010667 | negative regulation of cardiac muscle cell apoptotic process | 2/43 | 0.06 | 24.53 | 6.73 | 3.01E-03 | **2.24E-02** | 1.40E-02 | 2 |
| Prominent T-wave | GO:0010765 | positive regulation of sodium ion transport | 2/43 | 0.06 | 24.53 | 6.73 | 3.01E-03 | **2.24E-02** | 1.40E-02 | 2 |
| Prominent T-wave | GO:0032373 | positive regulation of sterol transport | 2/43 | 0.06 | 24.53 | 6.73 | 3.01E-03 | **2.24E-02** | 1.40E-02 | 2 |
| Prominent T-wave | GO:0032376 | positive regulation of cholesterol transport | 2/43 | 0.06 | 24.53 | 6.73 | 3.01E-03 | **2.24E-02** | 1.40E-02 | 2 |
| Prominent T-wave | GO:0003230 | cardiac atrium development | 2/43 | 0.05 | 23.87 | 6.63 | 3.17E-03 | **2.36E-02** | 1.47E-02 | 2 |
| Prominent T-wave | GO:0032386 | regulation of intracellular transport | 4/43 | 0.01 | 6.49 | 4.35 | 3.28E-03 | **2.43E-02** | 1.51E-02 | 4 |
| Prominent T-wave | GO:0007259 | cell surface receptor signaling pathway via JAK-STAT | 3/43 | 0.02 | 10.03 | 4.96 | 3.31E-03 | **2.44E-02** | 1.52E-02 | 3 |
| Prominent T-wave | GO:0001934 | positive regulation of protein phosphorylation | 5/43 | 0.01 | 4.85 | 3.96 | 3.52E-03 | **2.54E-02** | 1.58E-02 | 5 |
| Prominent T-wave | GO:0003180 | aortic valve morphogenesis | 2/43 | 0.05 | 22.64 | 6.45 | 3.52E-03 | **2.54E-02** | 1.58E-02 | 2 |
| Prominent T-wave | GO:0010664 | negative regulation of striated muscle cell apoptotic process | 2/43 | 0.05 | 22.64 | 6.45 | 3.52E-03 | **2.54E-02** | 1.58E-02 | 2 |
| Prominent T-wave | GO:0060323 | head morphogenesis | 2/43 | 0.05 | 22.64 | 6.45 | 3.52E-03 | **2.54E-02** | 1.58E-02 | 2 |
| Prominent T-wave | GO:0060392 | negative regulation of SMAD protein signal transduction | 2/43 | 0.05 | 22.64 | 6.45 | 3.52E-03 | **2.54E-02** | 1.58E-02 | 2 |
| Prominent T-wave | GO:0030879 | mammary gland development | 3/43 | 0.02 | 9.74 | 4.87 | 3.60E-03 | **2.59E-02** | 1.61E-02 | 3 |
| Prominent T-wave | GO:0048565 | digestive tract development | 3/43 | 0.02 | 9.67 | 4.85 | 3.67E-03 | **2.61E-02** | 1.62E-02 | 3 |
| Prominent T-wave | GO:0051592 | response to calcium ion | 3/43 | 0.02 | 9.67 | 4.85 | 3.67E-03 | **2.61E-02** | 1.62E-02 | 3 |
| Prominent T-wave | GO:0014912 | negative regulation of smooth muscle cell migration | 2/43 | 0.05 | 22.08 | 6.36 | 3.70E-03 | **2.61E-02** | 1.62E-02 | 2 |
| Prominent T-wave | GO:0045923 | positive regulation of fatty acid metabolic process | 2/43 | 0.05 | 22.08 | 6.36 | 3.70E-03 | **2.61E-02** | 1.62E-02 | 2 |
| Prominent T-wave | GO:0048536 | spleen development | 2/43 | 0.05 | 22.08 | 6.36 | 3.70E-03 | **2.61E-02** | 1.62E-02 | 2 |
| Prominent T-wave | GO:0035270 | endocrine system development | 3/43 | 0.02 | 9.60 | 4.83 | 3.75E-03 | **2.63E-02** | 1.64E-02 | 3 |
| Prominent T-wave | GO:0090288 | negative regulation of cellular response to growth factor stimulus | 3/43 | 0.02 | 9.53 | 4.81 | 3.83E-03 | **2.67E-02** | 1.66E-02 | 3 |
| Prominent T-wave | GO:0003203 | endocardial cushion morphogenesis | 2/43 | 0.05 | 21.54 | 6.27 | 3.88E-03 | **2.69E-02** | 1.67E-02 | 2 |

| | | | | | | | | | | |
|---|---|---|---|---|---|---|---|---|---|---|
| Prominent T-wave | GO:0035136 | forelimb morphogenesis | 2/43 | 0.05 | 21.54 | 6.27 | 3.88E-03 | **2.69E-02** | 1.67E-02 | 2 |
| Prominent T-wave | GO:0042391 | regulation of membrane potential | 5/43 | 0.01 | 4.74 | 3.89 | 3.89E-03 | **2.69E-02** | 1.67E-02 | 5 |
| Prominent T-wave | GO:0031623 | receptor internalization | 3/43 | 0.02 | 9.39 | 4.77 | 3.98E-03 | **2.74E-02** | 1.71E-02 | 3 |
| Prominent T-wave | GO:0021983 | pituitary gland development | 2/43 | 0.05 | 21.03 | 6.19 | 4.07E-03 | **2.78E-02** | 1.73E-02 | 2 |
| Prominent T-wave | GO:1904706 | negative regulation of vascular associated smooth muscle cell proliferation | 2/43 | 0.05 | 21.03 | 6.19 | 4.07E-03 | **2.78E-02** | 1.73E-02 | 2 |
| Prominent T-wave | GO:0007595 | lactation | 2/43 | 0.05 | 20.54 | 6.11 | 4.27E-03 | **2.89E-02** | 1.80E-02 | 2 |
| Prominent T-wave | GO:0060412 | ventricular septum morphogenesis | 2/43 | 0.05 | 20.54 | 6.11 | 4.27E-03 | **2.89E-02** | 1.80E-02 | 2 |
| Prominent T-wave | GO:0042327 | positive regulation of phosphorylation | 5/43 | 0.01 | 4.61 | 3.81 | 4.37E-03 | **2.95E-02** | 1.84E-02 | 5 |
| Prominent T-wave | GO:0055123 | digestive system development | 3/43 | 0.02 | 8.95 | 4.63 | 4.56E-03 | **3.06E-02** | 1.91E-02 | 3 |
| Prominent T-wave | GO:0048511 | rhythmic process | 4/43 | 0.01 | 5.91 | 4.07 | 4.59E-03 | **3.07E-02** | 1.91E-02 | 4 |
| Prominent T-wave | GO:0090090 | negative regulation of canonical Wnt signaling pathway | 3/43 | 0.02 | 8.89 | 4.61 | 4.65E-03 | **3.09E-02** | 1.93E-02 | 3 |
| Prominent T-wave | GO:0003176 | aortic valve development | 2/43 | 0.04 | 19.62 | 5.96 | 4.66E-03 | **3.09E-02** | 1.93E-02 | 2 |
| Prominent T-wave | GO:0120161 | regulation of cold-induced thermogenesis | 3/43 | 0.02 | 8.77 | 4.57 | 4.82E-03 | **3.19E-02** | 1.99E-02 | 3 |
| Prominent T-wave | GO:0048512 | circadian behavior | 2/43 | 0.04 | 19.20 | 5.89 | 4.87E-03 | **3.19E-02** | 1.99E-02 | 2 |
| Prominent T-wave | GO:0060443 | mammary gland morphogenesis | 2/43 | 0.04 | 19.20 | 5.89 | 4.87E-03 | **3.19E-02** | 1.99E-02 | 2 |
| Prominent T-wave | GO:0010563 | negative regulation of phosphorus metabolic process | 4/43 | 0.01 | 5.77 | 4.01 | 4.98E-03 | **3.23E-02** | 2.01E-02 | 4 |
| Prominent T-wave | GO:0045936 | negative regulation of phosphate metabolic process | 4/43 | 0.01 | 5.77 | 4.01 | 4.98E-03 | **3.23E-02** | 2.01E-02 | 4 |
| Prominent T-wave | GO:0010565 | regulation of cellular ketone metabolic process | 3/43 | 0.02 | 8.66 | 4.53 | 5.00E-03 | **3.23E-02** | 2.01E-02 | 3 |
| Prominent T-wave | GO:0106106 | cold-induced thermogenesis | 3/43 | 0.02 | 8.66 | 4.53 | 5.00E-03 | **3.23E-02** | 2.01E-02 | 3 |
| Prominent T-wave | GO:0030100 | regulation of endocytosis | 4/43 | 0.01 | 5.75 | 4.00 | 5.04E-03 | **3.23E-02** | 2.01E-02 | 4 |
| Prominent T-wave | GO:0010830 | regulation of myotube differentiation | 2/43 | 0.04 | 18.79 | 5.82 | 5.08E-03 | **3.23E-02** | 2.01E-02 | 2 |
| Prominent T-wave | GO:0042789 | mRNA transcription by RNA polymerase II | 2/43 | 0.04 | 18.79 | 5.82 | 5.08E-03 | **3.23E-02** | 2.01E-02 | 2 |
| Prominent T-wave | GO:0055010 | ventricular cardiac muscle tissue morphogenesis | 2/43 | 0.04 | 18.79 | 5.82 | 5.08E-03 | **3.23E-02** | 2.01E-02 | 2 |
| Prominent T-wave | GO:0006469 | negative regulation of protein kinase activity | 3/43 | 0.02 | 8.55 | 4.49 | 5.19E-03 | **3.29E-02** | 2.05E-02 | 3 |
| Prominent T-wave | GO:0007622 | rhythmic behavior | 2/43 | 0.04 | 18.40 | 5.75 | 5.29E-03 | **3.34E-02** | 2.08E-02 | 2 |
| Prominent T-wave | GO:0048754 | branching morphogenesis of an epithelial tube | 3/43 | 0.02 | 8.38 | 4.44 | 5.47E-03 | **3.44E-02** | 2.15E-02 | 3 |
| Prominent T-wave | GO:1905314 | semi-lunar valve development | 2/43 | 0.04 | 18.02 | 5.68 | 5.51E-03 | **3.45E-02** | 2.15E-02 | 2 |
| Prominent T-wave | GO:0007612 | learning | 3/43 | 0.02 | 8.33 | 4.42 | 5.57E-03 | **3.48E-02** | 2.17E-02 | 3 |
| Prominent T-wave | GO:0001666 | response to hypoxia | 4/43 | 0.01 | 5.57 | 3.91 | 5.64E-03 | **3.51E-02** | 2.19E-02 | 4 |
| Prominent T-wave | GO:0097696 | cell surface receptor signaling pathway via STAT | 3/43 | 0.02 | 8.28 | 4.41 | 5.66E-03 | **3.51E-02** | 2.19E-02 | 3 |
| Prominent T-wave | GO:0060976 | coronary vasculature development | 2/43 | 0.04 | 17.66 | 5.62 | 5.73E-03 | **3.54E-02** | 2.21E-02 | 2 |
| Prominent T-wave | GO:0050730 | regulation of peptidyl-tyrosine phosphorylation | 3/43 | 0.02 | 8.18 | 4.37 | 5.86E-03 | **3.61E-02** | 2.25E-02 | 3 |
| Prominent T-wave | GO:0008542 | visual learning | 2/43 | 0.04 | 17.32 | 5.56 | 5.95E-03 | **3.66E-02** | 2.28E-02 | 2 |
| Prominent T-wave | GO:2001236 | regulation of extrinsic apoptotic signaling pathway | 3/43 | 0.02 | 8.08 | 4.34 | 6.06E-03 | **3.71E-02** | 2.31E-02 | 3 |
| Prominent T-wave | GO:0009299 | mRNA transcription | 2/43 | 0.04 | 16.98 | 5.50 | 6.18E-03 | **3.74E-02** | 2.33E-02 | 2 |
| Prominent T-wave | GO:0010171 | body morphogenesis | 2/43 | 0.04 | 16.98 | 5.50 | 6.18E-03 | **3.74E-02** | 2.33E-02 | 2 |
| Prominent T-wave | GO:0045214 | sarcomere organization | 2/43 | 0.04 | 16.98 | 5.50 | 6.18E-03 | **3.74E-02** | 2.33E-02 | 2 |
| Prominent T-wave | GO:0033673 | negative regulation of kinase activity | 3/43 | 0.02 | 7.98 | 4.30 | 6.27E-03 | **3.77E-02** | 2.35E-02 | 3 |
| Prominent T-wave | GO:0051147 | regulation of muscle cell differentiation | 3/43 | 0.02 | 7.98 | 4.30 | 6.27E-03 | **3.77E-02** | 2.35E-02 | 3 |
| Prominent T-wave | GO:0006367 | transcription initiation at RNA polymerase II promoter | 3/43 | 0.02 | 7.93 | 4.29 | 6.37E-03 | **3.82E-02** | 2.38E-02 | 3 |
| Prominent T-wave | GO:0060324 | face development | 2/43 | 0.04 | 16.66 | 5.44 | 6.42E-03 | **3.83E-02** | 2.39E-02 | 2 |
| Prominent T-wave | GO:0036293 | response to decreased oxygen levels | 4/43 | 0.01 | 5.34 | 3.79 | 6.56E-03 | **3.90E-02** | 2.43E-02 | 4 |
| Prominent T-wave | GO:0010665 | regulation of cardiac muscle cell apoptotic process | 2/43 | 0.04 | 16.35 | 5.38 | 6.65E-03 | **3.90E-02** | 2.43E-02 | 2 |
| Prominent T-wave | GO:0010874 | regulation of cholesterol efflux | 2/43 | 0.04 | 16.35 | 5.38 | 6.65E-03 | **3.90E-02** | 2.43E-02 | 2 |
| Prominent T-wave | GO:0048146 | positive regulation of fibroblast proliferation | 2/43 | 0.04 | 16.35 | 5.38 | 6.65E-03 | **3.90E-02** | 2.43E-02 | 2 |
| Prominent T-wave | GO:0050873 | brown fat cell differentiation | 2/43 | 0.04 | 16.35 | 5.38 | 6.65E-03 | **3.90E-02** | 2.43E-02 | 2 |
| Prominent T-wave | GO:1990845 | adaptive thermogenesis | 3/43 | 0.02 | 7.79 | 4.24 | 6.69E-03 | **3.91E-02** | 2.44E-02 | 3 |
| Prominent T-wave | GO:0030857 | negative regulation of epithelial cell differentiation | 2/43 | 0.04 | 15.77 | 5.27 | 7.14E-03 | **4.15E-02** | 2.58E-02 | 2 |
| Prominent T-wave | GO:0086065 | cell communication involved in cardiac conduction | 2/43 | 0.04 | 15.77 | 5.27 | 7.14E-03 | **4.15E-02** | 2.58E-02 | 2 |
| Prominent T-wave | GO:0031400 | negative regulation of protein modification process | 4/43 | 0.01 | 5.16 | 3.70 | 7.34E-03 | **4.25E-02** | 2.65E-02 | 4 |
| Prominent T-wave | GO:0010659 | cardiac muscle cell apoptotic process | 2/43 | 0.04 | 15.49 | 5.22 | 7.39E-03 | **4.25E-02** | 2.65E-02 | 2 |
| Prominent T-wave | GO:0010662 | regulation of striated muscle cell apoptotic process | 2/43 | 0.04 | 15.49 | 5.22 | 7.39E-03 | **4.25E-02** | 2.65E-02 | 2 |
| Prominent T-wave | GO:0019216 | regulation of lipid metabolic process | 4/43 | 0.01 | 5.13 | 3.69 | 7.49E-03 | **4.29E-02** | 2.68E-02 | 4 |
| Prominent T-wave | GO:0010038 | response to metal ion | 4/43 | 0.01 | 5.12 | 3.68 | 7.57E-03 | **4.32E-02** | 2.69E-02 | 4 |
| Prominent T-wave | GO:0072132 | mesenchyme morphogenesis | 2/43 | 0.03 | 15.23 | 5.17 | 7.64E-03 | **4.35E-02** | 2.71E-02 | 2 |
| Prominent T-wave | GO:0001936 | regulation of endothelial cell proliferation | 3/43 | 0.02 | 7.40 | 4.10 | 7.71E-03 | **4.38E-02** | 2.73E-02 | 3 |
| Prominent T-wave | GO:0062012 | regulation of small molecule metabolic process | 4/43 | 0.01 | 5.08 | 3.66 | 7.80E-03 | **4.41E-02** | 2.75E-02 | 4 |
| Prominent T-wave | GO:0007632 | visual behavior | 2/43 | 0.03 | 14.97 | 5.12 | 7.90E-03 | **4.42E-02** | 2.76E-02 | 2 |
| Prominent T-wave | GO:0010656 | negative regulation of muscle cell apoptotic process | 2/43 | 0.03 | 14.97 | 5.12 | 7.90E-03 | **4.42E-02** | 2.76E-02 | 2 |
| Prominent T-wave | GO:0051480 | regulation of cytosolic calcium ion concentration | 2/43 | 0.03 | 14.97 | 5.12 | 7.90E-03 | **4.42E-02** | 2.76E-02 | 2 |
| Prominent T-wave | GO:0030178 | negative regulation of Wnt signaling pathway | 3/43 | 0.02 | 7.32 | 4.07 | 7.95E-03 | **4.44E-02** | 2.77E-02 | 3 |
| Prominent T-wave | GO:0010658 | striated muscle cell apoptotic process | 2/43 | 0.03 | 14.72 | 5.07 | 8.16E-03 | **4.54E-02** | 2.83E-02 | 2 |
| Prominent T-wave | GO:0001706 | endoderm formation | 2/43 | 0.03 | 14.48 | 5.02 | 8.42E-03 | **4.65E-02** | 2.90E-02 | 2 |
| Prominent T-wave | GO:0060612 | adipose tissue development | 2/43 | 0.03 | 14.48 | 5.02 | 8.42E-03 | **4.65E-02** | 2.90E-02 | 2 |
| Prominent T-wave | GO:0001659 | temperature homeostasis | 3/43 | 0.02 | 7.16 | 4.01 | 8.44E-03 | **4.65E-02** | 2.90E-02 | 3 |
| Prominent T-wave | GO:0003179 | heart valve morphogenesis | 2/43 | 0.03 | 14.24 | 4.98 | 8.69E-03 | **4.76E-02** | 2.97E-02 | 2 |
| Prominent T-wave | GO:0006940 | regulation of smooth muscle contraction | 2/43 | 0.03 | 14.24 | 4.98 | 8.69E-03 | **4.76E-02** | 2.97E-02 | 2 |
| Prominent T-wave | GO:0043010 | camera-type eye development | 4/43 | 0.01 | 4.88 | 3.55 | 8.93E-03 | **4.86E-02** | 3.03E-02 | 4 |
| Prominent T-wave | GO:0001764 | neuron migration | 3/43 | 0.02 | 7.01 | 3.96 | 8.95E-03 | **4.86E-02** | 3.03E-02 | 3 |
| Prominent T-wave | GO:0043462 | regulation of ATP-dependent activity | 2/43 | 0.03 | 14.02 | 4.93 | 8.97E-03 | **4.86E-02** | 3.03E-02 | 2 |
| Prominent T-wave | GO:0051090 | regulation of DNA-binding transcription factor activity | 4/43 | 0.01 | 4.87 | 3.54 | 9.02E-03 | **4.88E-02** | 3.04E-02 | 4 |
| Prominent T-wave | GO:0051348 | negative regulation of transferase activity | 3/43 | 0.02 | 6.97 | 3.94 | 9.07E-03 | **4.88E-02** | 3.04E-02 | 3 |
| Prominent T-wave | GO:0061138 | morphogenesis of a branching epithelium | 3/43 | 0.02 | 6.97 | 3.94 | 9.07E-03 | **4.88E-02** | 3.04E-02 | 3 |
| Wide-QRS | GO:0014706 | striated muscle tissue development | 8/16 | 0.02 | 22.39 | 12.94 | 6.38E-10 | **1.47E-07** | 7.41E-08 | 8 |
| Wide-QRS | GO:0048738 | cardiac muscle tissue development | 7/16 | 0.03 | 32.96 | 14.83 | 6.90E-10 | **1.47E-07** | 7.41E-08 | 7 |
| Wide-QRS | GO:0003015 | heart process | 7/16 | 0.03 | 31.70 | 14.53 | 9.05E-10 | **1.47E-07** | 7.41E-08 | 7 |
| Wide-QRS | GO:0060537 | muscle tissue development | 8/16 | 0.02 | 21.24 | 12.57 | 9.68E-10 | **1.47E-07** | 7.41E-08 | 8 |
| Wide-QRS | GO:0060048 | cardiac muscle contraction | 6/16 | 0.04 | 48.43 | 16.77 | 1.46E-09 | **1.77E-07** | 8.95E-08 | 6 |
| Wide-QRS | GO:0055117 | regulation of cardiac muscle contraction | 5/16 | 0.06 | 75.10 | 19.17 | 4.62E-09 | **4.68E-07** | 2.36E-07 | 5 |
| Wide-QRS | GO:0006941 | striated muscle contraction | 6/16 | 0.03 | 36.70 | 14.51 | 7.75E-09 | **6.72E-07** | 3.39E-07 | 6 |
| Wide-QRS | GO:0008016 | regulation of heart contraction | 6/16 | 0.03 | 33.43 | 13.82 | 1.35E-08 | **9.76E-07** | 4.92E-07 | 6 |
| Wide-QRS | GO:0060419 | heart growth | 5/16 | 0.05 | 59.33 | 16.98 | 1.53E-08 | **9.76E-07** | 4.92E-07 | 5 |
| Wide-QRS | GO:0006942 | regulation of striated muscle contraction | 5/16 | 0.05 | 58.74 | 16.90 | 1.61E-08 | **9.76E-07** | 4.92E-07 | 5 |
| Wide-QRS | GO:0070252 | actin-mediated cell contraction | 5/16 | 0.04 | 51.59 | 15.80 | 3.09E-08 | **1.71E-06** | 8.61E-07 | 5 |
| Wide-QRS | GO:0060047 | heart contraction | 6/16 | 0.02 | 28.14 | 12.62 | 3.78E-08 | **1.91E-06** | 9.65E-07 | 6 |
| Wide-QRS | GO:1903522 | regulation of blood circulation | 6/16 | 0.02 | 26.67 | 12.27 | 5.20E-08 | **2.43E-06** | 1.23E-06 | 6 |
| Wide-QRS | GO:0003007 | heart morphogenesis | 6/16 | 0.02 | 25.98 | 12.10 | 6.07E-08 | **2.63E-06** | 1.33E-06 | 6 |
| Wide-QRS | GO:0030048 | actin filament-based movement | 5/16 | 0.04 | 42.38 | 14.27 | 8.30E-08 | **3.36E-06** | 1.70E-06 | 5 |
| Wide-QRS | GO:0006937 | regulation of muscle contraction | 5/16 | 0.03 | 34.10 | 12.74 | 2.46E-07 | **9.32E-06** | 4.70E-06 | 5 |
| Wide-QRS | GO:0006936 | muscle contraction | 6/16 | 0.02 | 19.89 | 10.48 | 2.94E-07 | **1.01E-05** | 5.09E-06 | 6 |
| Wide-QRS | GO:0035265 | organ growth | 5/16 | 0.03 | 32.78 | 12.48 | 2.99E-07 | **1.01E-05** | 5.09E-06 | 5 |
| Wide-QRS | GO:0086003 | cardiac muscle cell contraction | 4/16 | 0.05 | 55.84 | 14.72 | 6.54E-07 | **2.09E-05** | 1.05E-05 | 4 |
| Wide-QRS | GO:0055017 | cardiac muscle tissue growth | 4/16 | 0.04 | 51.59 | 14.13 | 8.99E-07 | **2.73E-05** | 1.38E-05 | 4 |
| Wide-QRS | GO:0061337 | cardiac conduction | 4/16 | 0.04 | 48.93 | 13.75 | 1.11E-06 | **3.21E-05** | 1.62E-05 | 4 |
| Wide-QRS | GO:0003012 | muscle system process | 6/16 | 0.01 | 15.31 | 9.07 | 1.36E-06 | **3.75E-05** | 1.89E-05 | 6 |
| Wide-QRS | GO:0002027 | regulation of heart rate | 4/16 | 0.04 | 45.20 | 13.19 | 1.53E-06 | **3.87E-05** | 1.95E-05 | 4 |
| Wide-QRS | GO:0003209 | cardiac atrium morphogenesis | 3/16 | 0.11 | 127.14 | 19.40 | 1.59E-06 | **3.87E-05** | 1.95E-05 | 3 |
| Wide-QRS | GO:0090257 | regulation of muscle system process | 5/16 | 0.02 | 23.36 | 10.42 | 1.60E-06 | **3.87E-05** | 1.95E-05 | 5 |
| Wide-QRS | GO:0086004 | regulation of cardiac muscle cell contraction | 3/16 | 0.09 | 101.71 | 17.32 | 3.16E-06 | **7.38E-05** | 3.72E-05 | 3 |
| Wide-QRS | GO:0003231 | cardiac ventricle development | 4/16 | 0.03 | 37.08 | 11.90 | 3.37E-06 | **7.57E-05** | 3.82E-05 | 4 |
| Wide-QRS | GO:0003161 | cardiac conduction system development | 3/16 | 0.08 | 96.21 | 16.84 | 3.75E-06 | **7.85E-05** | 3.96E-05 | 3 |
| Wide-QRS | GO:0003230 | cardiac atrium development | 3/16 | 0.08 | 96.21 | 16.84 | 3.75E-06 | **7.85E-05** | 3.96E-05 | 3 |
| Wide-QRS | GO:1903115 | regulation of actin filament-based movement | 3/16 | 0.07 | 86.83 | 15.98 | 5.13E-06 | **1.04E-04** | 5.24E-05 | 3 |
| Wide-QRS | GO:0003254 | regulation of membrane depolarization | 3/16 | 0.06 | 71.20 | 14.43 | 9.39E-06 | **1.84E-04** | 9.28E-05 | 3 |
| Wide-QRS | GO:0003205 | cardiac chamber development | 4/16 | 0.02 | 27.60 | 10.18 | 1.09E-05 | **2.06E-04** | 1.04E-04 | 4 |
| Wide-QRS | GO:0010665 | regulation of cardiac muscle cell apoptotic process | 3/16 | 0.06 | 65.92 | 13.87 | 1.19E-05 | **2.17E-04** | 1.10E-04 | 3 |
| Wide-QRS | GO:0055002 | striated muscle cell development | 4/16 | 0.02 | 26.82 | 10.02 | 1.22E-05 | **2.17E-04** | 1.10E-04 | 4 |
| Wide-QRS | GO:0086065 | cell communication involved in cardiac conduction | 3/16 | 0.05 | 63.57 | 13.62 | 1.32E-05 | **2.29E-04** | 1.16E-04 | 3 |
| Wide-QRS | GO:0010659 | cardiac muscle cell apoptotic process | 3/16 | 0.05 | 62.45 | 13.49 | 1.40E-05 | **2.29E-04** | 1.16E-04 | 3 |
| Wide-QRS | GO:0010662 | regulation of striated muscle cell apoptotic process | 3/16 | 0.05 | 62.45 | 13.49 | 1.40E-05 | **2.29E-04** | 1.16E-04 | 3 |
| Wide-QRS | GO:0010658 | striated muscle cell apoptotic process | 3/16 | 0.05 | 59.33 | 13.14 | 1.63E-05 | **2.54E-04** | 1.28E-04 | 3 |
| Wide-QRS | GO:0055008 | cardiac muscle tissue morphogenesis | 3/16 | 0.05 | 59.33 | 13.14 | 1.63E-05 | **2.54E-04** | 1.28E-04 | 3 |
| Wide-QRS | GO:0060038 | cardiac muscle cell proliferation | 3/16 | 0.05 | 58.36 | 13.03 | 1.72E-05 | **2.60E-04** | 1.31E-04 | 3 |
| Wide-QRS | GO:0055001 | muscle cell development | 4/16 | 0.02 | 23.15 | 9.26 | 2.17E-05 | **3.14E-04** | 1.59E-04 | 4 |
| Wide-QRS | GO:0001947 | heart looping | 3/16 | 0.05 | 53.94 | 12.51 | 2.18E-05 | **3.14E-04** | 1.59E-04 | 3 |
| Wide-QRS | GO:0003208 | cardiac ventricle morphogenesis | 3/16 | 0.04 | 50.14 | 12.05 | 2.71E-05 | **3.74E-04** | 1.89E-04 | 3 |
| Wide-QRS | GO:0061371 | determination of heart left/right asymmetry | 3/16 | 0.04 | 50.14 | 12.05 | 2.71E-05 | **3.74E-04** | 1.89E-04 | 3 |
| Wide-QRS | GO:0003143 | embryonic heart tube morphogenesis | 3/16 | 0.04 | 49.44 | 11.96 | 2.83E-05 | **3.81E-04** | 1.92E-04 | 3 |
| Wide-QRS | GO:0060415 | muscle tissue morphogenesis | 3/16 | 0.04 | 48.77 | 11.87 | 2.95E-05 | **3.85E-04** | 1.95E-04 | 3 |
| Wide-QRS | GO:0060371 | regulation of atrial cardiac muscle cell membrane depolarization | 2/16 | 0.20 | 237.33 | 21.71 | 2.98E-05 | **3.85E-04** | 1.95E-04 | 2 |
| Wide-QRS | GO:0060420 | regulation of heart growth | 3/16 | 0.04 | 48.11 | 11.79 | 3.07E-05 | **3.88E-04** | 1.96E-04 | 3 |
| Wide-QRS | GO:0030239 | myofibril assembly | 3/16 | 0.04 | 46.23 | 11.55 | 3.46E-05 | **4.28E-04** | 2.16E-04 | 3 |
| Wide-QRS | GO:0086016 | AV node cell action potential | 2/16 | 0.18 | 215.75 | 20.69 | 3.65E-05 | **4.34E-04** | 2.19E-04 | 2 |
| Wide-QRS | GO:0086027 | AV node cell to bundle of His cell signaling | 2/16 | 0.18 | 215.75 | 20.69 | 3.65E-05 | **4.34E-04** | 2.19E-04 | 2 |
| Wide-QRS | GO:0048644 | muscle organ morphogenesis | 3/16 | 0.04 | 43.95 | 11.25 | 4.02E-05 | **4.70E-04** | 2.37E-04 | 3 |
| Wide-QRS | GO:0002028 | regulation of sodium ion transport | 3/16 | 0.04 | 43.41 | 11.18 | 4.18E-05 | **4.78E-04** | 2.41E-04 | 3 |
| Wide-QRS | GO:0086067 | AV node cell to bundle of His cell communication | 2/16 | 0.17 | 197.77 | 19.80 | 4.37E-05 | **4.92E-04** | 2.48E-04 | 2 |
| Wide-QRS | GO:0014855 | striated muscle cell proliferation | 3/16 | 0.04 | 41.88 | 10.97 | 4.65E-05 | **5.04E-04** | 2.54E-04 | 3 |
| Wide-QRS | GO:0086001 | cardiac muscle cell action potential | 3/16 | 0.04 | 41.88 | 10.97 | 4.65E-05 | **5.04E-04** | 2.54E-04 | 3 |
| Wide-QRS | GO:0006814 | sodium ion transport | 4/16 | 0.02 | 18.91 | 8.30 | 4.79E-05 | **5.04E-04** | 2.54E-04 | 4 |
| Wide-QRS | GO:0035050 | embryonic heart tube development | 3/16 | 0.03 | 41.39 | 10.90 | 4.82E-05 | **5.04E-04** | 2.54E-04 | 3 |
| Wide-QRS | GO:0055013 | cardiac muscle cell development | 3/16 | 0.03 | 40.45 | 10.77 | 5.16E-05 | **5.31E-04** | 2.68E-04 | 3 |
| Wide-QRS | GO:0007512 | adult heart development | 2/16 | 0.14 | 169.52 | 18.32 | 6.02E-05 | **6.09E-04** | 3.08E-04 | 2 |
| Wide-QRS | GO:0010660 | regulation of muscle cell apoptotic process | 3/16 | 0.03 | 37.47 | 10.35 | 6.48E-05 | **6.35E-04** | 3.20E-04 | 3 |
| Wide-QRS | GO:0055006 | cardiac cell development | 3/16 | 0.03 | 37.47 | 10.35 | 6.48E-05 | **6.35E-04** | 3.20E-04 | 3 |
| Wide-QRS | GO:0051899 | membrane depolarization | 3/16 | 0.03 | 36.70 | 10.24 | 6.90E-05 | **6.49E-04** | 3.27E-04 | 3 |
| Wide-QRS | GO:0060413 | atrial septum morphogenesis | 2/16 | 0.13 | 158.22 | 17.69 | 6.95E-05 | **6.49E-04** | 3.27E-04 | 2 |
| Wide-QRS | GO:0086069 | bundle of His cell to Purkinje myocyte communication | 2/16 | 0.13 | 158.22 | 17.69 | 6.95E-05 | **6.49E-04** | 3.27E-04 | 2 |
| Wide-QRS | GO:0010657 | muscle cell apoptotic process | 3/16 | 0.03 | 35.25 | 10.02 | 7.78E-05 | **7.16E-04** | 3.61E-04 | 3 |
| Wide-QRS | GO:0003300 | cardiac muscle hypertrophy | 3/16 | 0.03 | 34.90 | 9.97 | 8.01E-05 | **7.26E-04** | 3.66E-04 | 3 |
| Wide-QRS | GO:0046620 | regulation of organ growth | 3/16 | 0.03 | 34.56 | 9.92 | 8.25E-05 | **7.36E-04** | 3.72E-04 | 3 |
| Wide-QRS | GO:0014897 | striated muscle hypertrophy | 3/16 | 0.03 | 33.90 | 9.82 | 8.73E-05 | **7.68E-04** | 3.88E-04 | 3 |
| Wide-QRS | GO:0014896 | muscle hypertrophy | 3/16 | 0.03 | 33.27 | 9.72 | 9.24E-05 | **8.01E-04** | 4.04E-04 | 3 |
| Wide-QRS | GO:0051146 | striated muscle cell differentiation | 4/16 | 0.01 | 15.12 | 7.33 | 1.14E-04 | **9.76E-04** | 4.93E-04 | 4 |
| Wide-QRS | GO:0003215 | cardiac right ventricle morphogenesis | 2/16 | 0.10 | 118.66 | 15.29 | 1.25E-04 | **1.06E-03** | 5.33E-04 | 2 |
| Wide-QRS | GO:0043500 | muscle adaptation | 3/16 | 0.02 | 29.18 | 9.07 | 1.36E-04 | **1.13E-03** | 5.72E-04 | 3 |
| Wide-QRS | GO:0003228 | atrial cardiac muscle tissue development | 2/16 | 0.09 | 107.88 | 14.57 | 1.52E-04 | **1.25E-03** | 6.30E-04 | 2 |
| Wide-QRS | GO:0003206 | cardiac chamber morphogenesis | 3/16 | 0.02 | 27.60 | 8.80 | 1.61E-04 | **1.30E-03** | 6.57E-04 | 3 |
| Wide-QRS | GO:0003283 | atrial septum development | 2/16 | 0.09 | 103.18 | 14.24 | 1.67E-04 | **1.33E-03** | 6.70E-04 | 2 |
| Wide-QRS | GO:0055007 | cardiac muscle cell differentiation | 3/16 | 0.02 | 27.17 | 8.73 | 1.68E-04 | **1.33E-03** | 6.70E-04 | 3 |
| Wide-QRS | GO:0007368 | determination of left/right symmetry | 3/16 | 0.02 | 25.98 | 8.52 | 1.92E-04 | **1.50E-03** | 7.55E-04 | 3 |
| Wide-QRS | GO:0010927 | cellular component assembly involved in morphogenesis | 3/16 | 0.02 | 25.43 | 8.42 | 2.05E-04 | **1.55E-03** | 7.84E-04 | 3 |
| Wide-QRS | GO:0032989 | cellular anatomical entity morphogenesis | 3/16 | 0.02 | 25.43 | 8.42 | 2.05E-04 | **1.55E-03** | 7.84E-04 | 3 |
| Wide-QRS | GO:0007517 | muscle organ development | 4/16 | 0.01 | 12.86 | 6.68 | 2.12E-04 | **1.58E-03** | 7.99E-04 | 4 |
| Wide-QRS | GO:0002026 | regulation of the force of heart contraction | 2/16 | 0.08 | 91.28 | 13.38 | 2.14E-04 | **1.58E-03** | 7.99E-04 | 2 |
| Wide-QRS | GO:0060972 | left/right pattern formation | 3/16 | 0.02 | 24.72 | 8.30 | 2.23E-04 | **1.63E-03** | 8.21E-04 | 3 |
| Wide-QRS | GO:0009799 | specification of symmetry | 3/16 | 0.02 | 24.22 | 8.21 | 2.37E-04 | **1.69E-03** | 8.52E-04 | 3 |
| Wide-QRS | GO:0009855 | determination of bilateral symmetry | 3/16 | 0.02 | 24.22 | 8.21 | 2.37E-04 | **1.69E-03** | 8.52E-04 | 3 |
| Wide-QRS | GO:0086010 | membrane depolarization during action potential | 2/16 | 0.07 | 79.11 | 12.43 | 2.86E-04 | **2.02E-03** | 1.02E-03 | 2 |
| Wide-QRS | GO:0086019 | cell-cell signaling involved in cardiac conduction | 2/16 | 0.06 | 76.56 | 12.23 | 3.05E-04 | **2.13E-03** | 1.07E-03 | 2 |
| Wide-QRS | GO:0035051 | cardiocyte differentiation | 3/16 | 0.02 | 21.32 | 7.66 | 3.44E-04 | **2.37E-03** | 1.20E-03 | 3 |
| Wide-QRS | GO:0042692 | muscle cell differentiation | 4/16 | 0.01 | 10.99 | 6.10 | 3.87E-04 | **2.64E-03** | 1.33E-03 | 4 |
| Wide-QRS | GO:0001508 | action potential | 3/16 | 0.02 | 20.11 | 7.42 | 4.08E-04 | **2.72E-03** | 1.37E-03 | 3 |
| Wide-QRS | GO:0010667 | negative regulation of cardiac muscle cell apoptotic process | 2/16 | 0.06 | 65.92 | 11.32 | 4.13E-04 | **2.72E-03** | 1.37E-03 | 2 |
| Wide-QRS | GO:0010765 | positive regulation of sodium ion transport | 2/16 | 0.06 | 65.92 | 11.32 | 4.13E-04 | **2.72E-03** | 1.37E-03 | 2 |
| Wide-QRS | GO:0003180 | aortic valve morphogenesis | 2/16 | 0.05 | 60.85 | 10.87 | 4.84E-04 | **3.11E-03** | 1.57E-03 | 2 |
| Wide-QRS | GO:0010664 | negative regulation of striated muscle cell apoptotic process | 2/16 | 0.05 | 60.85 | 10.87 | 4.84E-04 | **3.11E-03** | 1.57E-03 | 2 |
| Wide-QRS | GO:0035725 | sodium ion transmembrane transport | 3/16 | 0.02 | 18.94 | 7.18 | 4.87E-04 | **3.11E-03** | 1.57E-03 | 3 |
| Wide-QRS | GO:0086091 | regulation of heart rate by cardiac conduction | 2/16 | 0.05 | 59.33 | 10.73 | 5.10E-04 | **3.22E-03** | 1.63E-03 | 2 |
| Wide-QRS | GO:0043269 | regulation of monoatomic ion transport | 4/16 | 0.01 | 9.89 | 5.73 | 5.77E-04 | **3.61E-03** | 1.82E-03 | 4 |
| Wide-QRS | GO:0034762 | regulation of transmembrane transport | 4/16 | 0.01 | 9.75 | 5.68 | 6.09E-04 | **3.77E-03** | 1.90E-03 | 4 |
| Wide-QRS | GO:0003176 | aortic valve development | 2/16 | 0.04 | 52.74 | 10.09 | 6.45E-04 | **3.96E-03** | 2.00E-03 | 2 |
| Wide-QRS | GO:0055010 | ventricular cardiac muscle tissue morphogenesis | 2/16 | 0.04 | 50.49 | 9.87 | 7.04E-04 | **4.27E-03** | 2.16E-03 | 2 |
| Wide-QRS | GO:0031032 | actomyosin structure organization | 3/16 | 0.01 | 16.48 | 6.65 | 7.29E-04 | **4.38E-03** | 2.21E-03 | 3 |
| Wide-QRS | GO:0060043 | regulation of cardiac muscle cell proliferation | 2/16 | 0.04 | 48.43 | 9.66 | 7.65E-04 | **4.51E-03** | 2.28E-03 | 2 |
| Wide-QRS | GO:1905314 | semi-lunar valve development | 2/16 | 0.04 | 48.43 | 9.66 | 7.65E-04 | **4.51E-03** | 2.28E-03 | 2 |
| Wide-QRS | GO:0045214 | sarcomere organization | 2/16 | 0.04 | 45.64 | 9.36 | 8.61E-04 | **5.03E-03** | 2.54E-03 | 2 |
| Wide-QRS | GO:1902305 | regulation of sodium ion transmembrane transport | 2/16 | 0.04 | 43.95 | 9.18 | 9.29E-04 | **5.37E-03** | 2.71E-03 | 2 |
| Wide-QRS | GO:0010656 | negative regulation of muscle cell apoptotic process | 2/16 | 0.03 | 40.22 | 8.76 | 1.11E-03 | **6.34E-03** | 3.20E-03 | 2 |
| Wide-QRS | GO:0033002 | muscle cell proliferation | 3/16 | 0.01 | 14.13 | 6.09 | 1.14E-03 | **6.46E-03** | 3.26E-03 | 3 |
| Wide-QRS | GO:0098900 | regulation of action potential | 2/16 | 0.03 | 38.91 | 8.61 | 1.18E-03 | **6.65E-03** | 3.36E-03 | 2 |
| Wide-QRS | GO:0003179 | heart valve morphogenesis | 2/16 | 0.03 | 38.28 | 8.54 | 1.22E-03 | **6.75E-03** | 3.40E-03 | 2 |
| Wide-QRS | GO:0086002 | cardiac muscle cell action potential involved in contraction | 2/16 | 0.03 | 38.28 | 8.54 | 1.22E-03 | **6.75E-03** | 3.40E-03 | 2 |
| Wide-QRS | GO:0003229 | ventricular cardiac muscle tissue development | 2/16 | 0.03 | 37.67 | 8.47 | 1.26E-03 | **6.90E-03** | 3.48E-03 | 2 |
| Wide-QRS | GO:0055021 | regulation of cardiac muscle tissue growth | 2/16 | 0.03 | 34.90 | 8.13 | 1.47E-03 | **7.96E-03** | 4.02E-03 | 2 |
| Wide-QRS | GO:0003281 | ventricular septum development | 2/16 | 0.03 | 32.07 | 7.78 | 1.74E-03 | **9.24E-03** | 4.66E-03 | 2 |
| Wide-QRS | GO:0060411 | cardiac septum morphogenesis | 2/16 | 0.03 | 32.07 | 7.78 | 1.74E-03 | **9.24E-03** | 4.66E-03 | 2 |
| Wide-QRS | GO:0003170 | heart valve development | 2/16 | 0.03 | 31.64 | 7.72 | 1.78E-03 | **9.41E-03** | 4.75E-03 | 2 |
| Wide-QRS | GO:0048562 | embryonic organ morphogenesis | 3/16 | 0.01 | 11.87 | 5.51 | 1.88E-03 | **9.83E-03** | 4.96E-03 | 3 |
| Wide-QRS | GO:0071277 | cellular response to calcium ion | 2/16 | 0.03 | 30.43 | 7.56 | 1.93E-03 | **9.99E-03** | 5.04E-03 | 2 |
| Wide-QRS | GO:0035914 | skeletal muscle cell differentiation | 2/16 | 0.03 | 29.67 | 7.46 | 2.02E-03 | **1.04E-02** | 5.26E-03 | 2 |
| Wide-QRS | GO:0048638 | regulation of developmental growth | 3/16 | 0.01 | 10.95 | 5.26 | 2.36E-03 | **1.20E-02** | 6.07E-03 | 3 |
| Wide-QRS | GO:0060562 | epithelial tube morphogenesis | 3/16 | 0.01 | 10.75 | 5.20 | 2.48E-03 | **1.26E-02** | 6.34E-03 | 3 |
| Wide-QRS | GO:0060485 | mesenchyme development | 3/16 | 0.01 | 10.44 | 5.11 | 2.70E-03 | **1.36E-02** | 6.84E-03 | 3 |
| Wide-QRS | GO:0033273 | response to vitamin | 2/16 | 0.02 | 25.52 | 6.88 | 2.72E-03 | **1.36E-02** | 6.84E-03 | 2 |
| Wide-QRS | GO:0042475 | odontogenesis of dentin-containing tooth | 2/16 | 0.02 | 25.25 | 6.84 | 2.78E-03 | **1.37E-02** | 6.93E-03 | 2 |
| Wide-QRS | GO:0043502 | regulation of muscle adaptation | 2/16 | 0.02 | 24.72 | 6.77 | 2.90E-03 | **1.42E-02** | 7.16E-03 | 2 |
| Wide-QRS | GO:0034765 | regulation of monoatomic ion transmembrane transport | 3/16 | 0.01 | 10.06 | 5.00 | 3.01E-03 | **1.46E-02** | 7.36E-03 | 3 |
| Wide-QRS | GO:0003279 | cardiac septum development | 2/16 | 0.02 | 21.38 | 6.25 | 3.85E-03 | **1.86E-02** | 9.37E-03 | 2 |

| | | | | | | | | | | |
|---|---|---|---|---|---|---|---|---|---|---|
| Wide-QRS | GO:0032970 | regulation of actin filament-based process | 3/16 | 0.01 | 9.01 | 4.67 | 4.09E-03 | **1.96E-02** | 9.87E-03 | 3 |
| Wide-QRS | GO:0010959 | regulation of metal ion transport | 3/16 | 0.01 | 8.73 | 4.58 | 4.48E-03 | **2.12E-02** | 1.07E-02 | 3 |
| Wide-QRS | GO:0140694 | non-membrane-bounded organelle assembly | 3/16 | 0.01 | 8.38 | 4.47 | 5.02E-03 | **2.36E-02** | 1.19E-02 | 3 |
| Wide-QRS | GO:0003002 | regionalization | 3/16 | 0.01 | 8.28 | 4.43 | 5.19E-03 | **2.42E-02** | 1.22E-02 | 3 |
| Wide-QRS | GO:0042476 | odontogenesis | 2/16 | 0.01 | 17.45 | 5.59 | 5.72E-03 | **2.65E-02** | 1.34E-02 | 2 |
| Wide-QRS | GO:0051592 | response to calcium ion | 2/16 | 0.01 | 17.32 | 5.57 | 5.81E-03 | **2.67E-02** | 1.35E-02 | 2 |
| Wide-QRS | GO:0048568 | embryonic organ development | 3/16 | 0.01 | 7.77 | 4.26 | 6.18E-03 | **2.82E-02** | 1.42E-02 | 3 |
| Wide-QRS | GO:0042391 | regulation of membrane potential | 3/16 | 0.01 | 7.64 | 4.21 | 6.48E-03 | **2.94E-02** | 1.48E-02 | 3 |
| Wide-QRS | GO:0045598 | regulation of fat cell differentiation | 2/16 | 0.01 | 16.14 | 5.35 | 6.65E-03 | **2.99E-02** | 1.51E-02 | 2 |
| Wide-QRS | GO:0090090 | negative regulation of canonical Wnt signaling pathway | 2/16 | 0.01 | 15.93 | 5.31 | 6.83E-03 | **3.02E-02** | 1.53E-02 | 2 |
| Wide-QRS | GO:0007389 | pattern specification process | 3/16 | 0.01 | 7.48 | 4.16 | 6.88E-03 | **3.02E-02** | 1.53E-02 | 3 |
| Wide-QRS | GO:0016055 | Wnt signaling pathway | 3/16 | 0.01 | 7.48 | 4.16 | 6.88E-03 | **3.02E-02** | 1.53E-02 | 3 |
| Wide-QRS | GO:0002009 | morphogenesis of an epithelium | 3/16 | 0.01 | 7.12 | 4.03 | 7.87E-03 | **3.44E-02** | 1.74E-02 | 3 |
| Wide-QRS | GO:0007440 | foregut morphogenesis | 1/16 | 0.10 | 118.66 | 10.81 | 8.40E-03 | **3.62E-02** | 1.82E-02 | 1 |
| Wide-QRS | GO:0055015 | ventricular cardiac muscle cell development | 1/16 | 0.10 | 118.66 | 10.81 | 8.40E-03 | **3.62E-02** | 1.82E-02 | 1 |
| Wide-QRS | GO:0007584 | response to nutrient | 2/16 | 0.01 | 14.13 | 4.96 | 8.61E-03 | **3.68E-02** | 1.86E-02 | 2 |
| Wide-QRS | GO:0060920 | cardiac pacemaker cell differentiation | 1/16 | 0.09 | 107.88 | 10.30 | 9.23E-03 | **3.81E-02** | 1.92E-02 | 1 |
| Wide-QRS | GO:0086070 | SA node cell to atrial cardiac muscle cell communication | 1/16 | 0.09 | 107.88 | 10.30 | 9.23E-03 | **3.81E-02** | 1.92E-02 | 1 |
| Wide-QRS | GO:0099624 | atrial cardiac muscle cell membrane repolarization | 1/16 | 0.09 | 107.88 | 10.30 | 9.23E-03 | **3.81E-02** | 1.92E-02 | 1 |
| Wide-QRS | GO:1901844 | regulation of cell communication by electrical coupling involved in cardiac conduction | 1/16 | 0.09 | 107.88 | 10.30 | 9.23E-03 | **3.81E-02** | 1.92E-02 | 1 |
| Wide-QRS | GO:2000650 | negative regulation of sodium ion transmembrane transporter activity | 1/16 | 0.09 | 107.88 | 10.30 | 9.23E-03 | **3.81E-02** | 1.92E-02 | 1 |
| Wide-QRS | GO:0007519 | skeletal muscle tissue development | 2/16 | 0.01 | 13.33 | 4.80 | 9.62E-03 | **3.92E-02** | 1.98E-02 | 2 |
| Wide-QRS | GO:0046777 | protein autophosphorylation | 2/16 | 0.01 | 13.18 | 4.77 | 9.83E-03 | **3.92E-02** | 1.98E-02 | 2 |
| Wide-QRS | GO:0030178 | negative regulation of Wnt signaling pathway | 2/16 | 0.01 | 13.11 | 4.75 | 9.93E-03 | **3.92E-02** | 1.98E-02 | 2 |
| Wide-QRS | GO:0003207 | cardiac chamber formation | 1/16 | 0.08 | 98.89 | 9.85 | 1.01E-02 | **3.92E-02** | 1.98E-02 | 1 |
| Wide-QRS | GO:0003263 | cardioblast proliferation | 1/16 | 0.08 | 98.89 | 9.85 | 1.01E-02 | **3.92E-02** | 1.98E-02 | 1 |
| Wide-QRS | GO:0003264 | regulation of cardioblast proliferation | 1/16 | 0.08 | 98.89 | 9.85 | 1.01E-02 | **3.92E-02** | 1.98E-02 | 1 |
| Wide-QRS | GO:0014854 | response to inactivity | 1/16 | 0.08 | 98.89 | 9.85 | 1.01E-02 | **3.92E-02** | 1.98E-02 | 1 |
| Wide-QRS | GO:0070528 | protein kinase C signaling | 1/16 | 0.08 | 98.89 | 9.85 | 1.01E-02 | **3.92E-02** | 1.98E-02 | 1 |
| Wide-QRS | GO:0072182 | regulation of nephron tubule epithelial cell differentiation | 1/16 | 0.08 | 98.89 | 9.85 | 1.01E-02 | **3.92E-02** | 1.98E-02 | 1 |
| Wide-QRS | GO:0071248 | cellular response to metal ion | 2/16 | 0.01 | 12.97 | 4.72 | 1.01E-02 | **3.92E-02** | 1.98E-02 | 2 |
| Wide-QRS | GO:0010642 | negative regulation of platelet-derived growth factor receptor signaling pathway | 1/16 | 0.08 | 91.28 | 9.46 | 1.09E-02 | **4.14E-02** | 2.09E-02 | 1 |
| Wide-QRS | GO:0036302 | atrioventricular canal development | 1/16 | 0.08 | 91.28 | 9.46 | 1.09E-02 | **4.14E-02** | 2.09E-02 | 1 |
| Wide-QRS | GO:0070561 | vitamin D receptor signaling pathway | 1/16 | 0.08 | 91.28 | 9.46 | 1.09E-02 | **4.14E-02** | 2.09E-02 | 1 |
| Wide-QRS | GO:0060538 | skeletal muscle organ development | 2/16 | 0.01 | 12.36 | 4.59 | 1.11E-02 | **4.19E-02** | 2.12E-02 | 2 |
| Wide-QRS | GO:0022898 | regulation of transmembrane transporter activity | 2/16 | 0.01 | 12.05 | 4.53 | 1.17E-02 | **4.22E-02** | 2.13E-02 | 2 |
| Wide-QRS | GO:0003222 | ventricular trabecula myocardium morphogenesis | 1/16 | 0.07 | 84.76 | 9.10 | 1.17E-02 | **4.22E-02** | 2.13E-02 | 1 |
| Wide-QRS | GO:0014874 | response to stimulus involved in regulation of muscle adaptation | 1/16 | 0.07 | 84.76 | 9.10 | 1.17E-02 | **4.22E-02** | 2.13E-02 | 1 |
| Wide-QRS | GO:0030049 | muscle filament sliding | 1/16 | 0.07 | 84.76 | 9.10 | 1.17E-02 | **4.22E-02** | 2.13E-02 | 1 |
| Wide-QRS | GO:0060911 | cardiac cell fate commitment | 1/16 | 0.07 | 84.76 | 9.10 | 1.17E-02 | **4.22E-02** | 2.13E-02 | 1 |
| Wide-QRS | GO:0072160 | nephron tubule epithelial cell differentiation | 1/16 | 0.07 | 84.76 | 9.10 | 1.17E-02 | **4.22E-02** | 2.13E-02 | 1 |
| Wide-QRS | GO:1901077 | regulation of relaxation of muscle | 1/16 | 0.07 | 84.76 | 9.10 | 1.17E-02 | **4.22E-02** | 2.13E-02 | 1 |
| Wide-QRS | GO:1902306 | negative regulation of sodium ion transmembrane transport | 1/16 | 0.07 | 84.76 | 9.10 | 1.17E-02 | **4.22E-02** | 2.13E-02 | 1 |
| Wide-QRS | GO:0033189 | response to vitamin A | 1/16 | 0.07 | 79.11 | 8.79 | 1.26E-02 | **4.41E-02** | 2.23E-02 | 1 |
| Wide-QRS | GO:0043374 | CD8-positive, alpha-beta T cell differentiation | 1/16 | 0.07 | 79.11 | 8.79 | 1.26E-02 | **4.41E-02** | 2.23E-02 | 1 |
| Wide-QRS | GO:0055012 | ventricular cardiac muscle cell differentiation | 1/16 | 0.07 | 79.11 | 8.79 | 1.26E-02 | **4.41E-02** | 2.23E-02 | 1 |
| Wide-QRS | GO:0060347 | heart trabecula formation | 1/16 | 0.07 | 79.11 | 8.79 | 1.26E-02 | **4.41E-02** | 2.23E-02 | 1 |
| Wide-QRS | GO:0003188 | heart valve formation | 1/16 | 0.06 | 74.16 | 8.50 | 1.34E-02 | **4.52E-02** | 2.28E-02 | 1 |
| Wide-QRS | GO:0010649 | regulation of cell communication by electrical coupling | 1/16 | 0.06 | 74.16 | 8.50 | 1.34E-02 | **4.52E-02** | 2.28E-02 | 1 |
| Wide-QRS | GO:0010832 | negative regulation of myotube differentiation | 1/16 | 0.06 | 74.16 | 8.50 | 1.34E-02 | **4.52E-02** | 2.28E-02 | 1 |
| Wide-QRS | GO:0033275 | actin-myosin filament sliding | 1/16 | 0.06 | 74.16 | 8.50 | 1.34E-02 | **4.52E-02** | 2.28E-02 | 1 |
| Wide-QRS | GO:0060841 | venous blood vessel development | 1/16 | 0.06 | 74.16 | 8.50 | 1.34E-02 | **4.52E-02** | 2.28E-02 | 1 |
| Wide-QRS | GO:0090336 | positive regulation of brown fat cell differentiation | 1/16 | 0.06 | 74.16 | 8.50 | 1.34E-02 | **4.52E-02** | 2.28E-02 | 1 |
| Wide-QRS | GO:2000696 | regulation of epithelial cell differentiation involved in kidney development | 1/16 | 0.06 | 74.16 | 8.50 | 1.34E-02 | **4.52E-02** | 2.28E-02 | 1 |
| Wide-QRS | GO:0043270 | positive regulation of monoatomic ion transport | 2/16 | 0.01 | 11.04 | 4.30 | 1.38E-02 | **4.63E-02** | 2.34E-02 | 2 |
| Wide-QRS | GO:0050679 | positive regulation of epithelial cell proliferation | 2/16 | 0.01 | 10.99 | 4.29 | 1.39E-02 | **4.64E-02** | 2.34E-02 | 2 |
| Wide-QRS | GO:0042693 | muscle cell fate commitment | 1/16 | 0.06 | 69.80 | 8.24 | 1.42E-02 | **4.67E-02** | 2.36E-02 | 1 |
| Wide-QRS | GO:0043517 | positive regulation of DNA damage response, signal transduction by p53 class mediator | 1/16 | 0.06 | 69.80 | 8.24 | 1.42E-02 | **4.67E-02** | 2.36E-02 | 1 |
| Wide-QRS | GO:1902033 | regulation of hematopoietic stem cell proliferation | 1/16 | 0.06 | 69.80 | 8.24 | 1.42E-02 | **4.67E-02** | 2.36E-02 | 1 |
| Wide-QRS | GO:0009612 | response to mechanical stimulus | 2/16 | 0.01 | 10.69 | 4.22 | 1.47E-02 | **4.74E-02** | 2.39E-02 | 2 |
| Wide-QRS | GO:0032409 | regulation of transporter activity | 2/16 | 0.01 | 10.55 | 4.18 | 1.50E-02 | **4.74E-02** | 2.39E-02 | 2 |
| Wide-QRS | GO:0010002 | cardioblast differentiation | 1/16 | 0.06 | 65.92 | 8.00 | 1.51E-02 | **4.74E-02** | 2.39E-02 | 1 |
| Wide-QRS | GO:0010663 | positive regulation of striated muscle cell apoptotic process | 1/16 | 0.06 | 65.92 | 8.00 | 1.51E-02 | **4.74E-02** | 2.39E-02 | 1 |
| Wide-QRS | GO:0010666 | positive regulation of cardiac muscle cell apoptotic process | 1/16 | 0.06 | 65.92 | 8.00 | 1.51E-02 | **4.74E-02** | 2.39E-02 | 1 |
| Wide-QRS | GO:0010766 | negative regulation of sodium ion transport | 1/16 | 0.06 | 65.92 | 8.00 | 1.51E-02 | **4.74E-02** | 2.39E-02 | 1 |
| Wide-QRS | GO:0055119 | relaxation of cardiac muscle | 1/16 | 0.06 | 65.92 | 8.00 | 1.51E-02 | **4.74E-02** | 2.39E-02 | 1 |
| Wide-QRS | GO:1905209 | positive regulation of cardiocyte differentiation | 1/16 | 0.06 | 65.92 | 8.00 | 1.51E-02 | **4.74E-02** | 2.39E-02 | 1 |
| Wide-QRS | GO:0055003 | cardiac myofibril assembly | 1/16 | 0.05 | 62.45 | 7.78 | 1.59E-02 | **4.83E-02** | 2.43E-02 | 1 |
| Wide-QRS | GO:0061323 | cell proliferation involved in heart morphogenesis | 1/16 | 0.05 | 62.45 | 7.78 | 1.59E-02 | **4.83E-02** | 2.43E-02 | 1 |
| Wide-QRS | GO:0086014 | atrial cardiac muscle cell action potential | 1/16 | 0.05 | 62.45 | 7.78 | 1.59E-02 | **4.83E-02** | 2.43E-02 | 1 |
| Wide-QRS | GO:0086026 | atrial cardiac muscle cell to AV node cell signaling | 1/16 | 0.05 | 62.45 | 7.78 | 1.59E-02 | **4.83E-02** | 2.43E-02 | 1 |
| Wide-QRS | GO:0086066 | atrial cardiac muscle cell to AV node cell communication | 1/16 | 0.05 | 62.45 | 7.78 | 1.59E-02 | **4.83E-02** | 2.43E-02 | 1 |
| Wide-QRS | GO:1902514 | regulation of calcium ion transmembrane transport via high voltage-gated calcium channel | 1/16 | 0.05 | 62.45 | 7.78 | 1.59E-02 | **4.83E-02** | 2.43E-02 | 1 |
| Wide-QRS | GO:2000136 | regulation of cell proliferation involved in heart morphogenesis | 1/16 | 0.05 | 62.45 | 7.78 | 1.59E-02 | **4.83E-02** | 2.43E-02 | 1 |

Bold indicates Bonferroni adjusted $P < 0.05$. GSEA, gene set enrichment analyses. GO, gene ontology biological process.

Supplementary Table 18. Cox-models for incident risk of CVD for each PRS scaled on the standard deviation scale

| PRS Deep S-wave: Hazard ratio for cardiovascular risk | | | | | | |
|---|---|---|---|---|---|---|
| Type of CVD | Univariate Model | | | Multivariate Model | | |
| | HR | (95% CI) | P-Value | HR | (95% CI) | P-Value |
| AF | 0.97 | (0.96-0.98) | **< 0.001** | 0.97 | (0.96-0.98) | **< 0.001** |
| HF | 0.99 | (0.98-1.01) | 0.5 | - | - | - |
| CD | 1.04 | (1.01-1.06) | **0.001** | 1.04 | (1.01-1.06) | **0.002** |
| IHD | 0.98 | (0.97-0.99) | **0.002** | 0.98 | (0.97-0.99) | **< 0.001** |
| CM | 0.95 | (0.91-0.99) | 0.02 | 0.96 | (0.91-1) | 0.04 |
| CVD | 0.99 | (0.98-1) | **0.004** | 0.99 | (0.98-1) | **0.004** |
| PRS Ventricular heterogeneity: Hazard ratio for cardiovascular risk | | | | | | |
| AF | 1.02 | (1.01-1.03) | **< 0.001** | 1.02 | (1.01-1.03) | **< 0.001** |
| HF | 1.03 | (1.01-1.05) | **0.003** | 1.03 | (1.01-1.04) | **0.007** |
| CD | 0.97 | (0.96-0.99) | **0.003** | 0.97 | (0.96-0.99) | **0.005** |
| IHD | 1.01 | (1-1.02) | 0.07 | - | - | - |
| CM | 1.06 | (1.01-1.1) | 0.01 | 1.06 | (1.01-1.1) | 0.01 |
| CVD | 1.01 | (1-1.02) | 0.05 | - | - | - |
| PRS Prominent T-wave: Hazard ratio for cardiovascular risk | | | | | | |
| AF | 1.04 | (1.03-1.06) | **< 0.001** | 1.05 | (1.03-1.06) | **< 0.001** |
| HF | 1.00 | (0.98-1.01) | 0.64 | - | - | - |
| CD | 0.95 | (0.93-0.6) | **< 0.001** | 0.95 | (0.93-0.6) | **< 0.001** |
| IHD | 1.00 | (0.99-1.01) | 0.81 | - | - | - |
| CM | 0.98 | (0.94-1.02) | 0.34 | - | - | **-** |
| CVD | 1.00 | (1-1.01) | 0.52 | - | - | - |
| PRS Wide-QRS: Hazard ratio for cardiovascular risk | | | | | | |
| AF | 0.96 | (0.95-0.97) | **< 0.001** | 0.96 | (0.95-0.97) | **< 0.001** |
| HF | 0.97 | (0.95-0.99) | **< 0.001** | 0.97 | (0.95-0.99) | **0.002** |
| CD | 1.07 | (1.05-1.09) | **< 0.001** | 1.07 | (1.05-1.09) | **< 0.001** |
| IHD | 0.99 | (0.98-1.00) | 0.23 | - | - | - |
| CM | 0.97 | (0.93-1.01) | 0.11 | - | - | **-** |
| CVD | 1.00 | (0.99-1.01 | 0.99 | - | - | - |

Bold indicates Bonferroni adjusted $P < 0.008$.

PRS, polygenic risk score. AF, atrial fibrillation. HF, heart failure. CD, conduction disorders. IHD, ischemic heart disease. CVD, cardiovascular disease. HR, hazard ratio. CI, confidence interval.

**Supplementary Table 19. Percentage variance explained of transformed ECG phenotype scores by each cluster PRS**

| Phenotype score | R2 | Estimate | Standard error | P-Value |
| --- | --- | --- | --- | --- |
| Deep S-wave | 0.02 | 0.15 | 0.004 | <0.001 |
| Ventricular heterogeneity | 0.02 | 0.13 | 0.004 | <0.001 |
| Prominent T-wave | 0.03 | 0.18 | 0.004 | <0.001 |
| Wide-QRS | 0.02 | 0.13 | 0.004 | <0.001 |

R2, coefficient of determination.

**Supplementary Table 20. PRS-based PHEWAS results each PRS phenotype score**

| PRS Phenotype score | Phecode | Beta | Standard error | OR | Cases (N) | Controls (N) | Description | Group | P-Value |
|---|---|---|---|---|---|---|---|---|---|
| Prominent T-wave | 427.2 | 0.07 | 0.01 | 1.07 | 4798 | 359107 | Atrial fibrillation and flutter | circulatory system | < 1.67 × 10−4 |
| Wide-QRS | 426.3 | 0.28 | 0.06 | 1.33 | 249 | 363656 | Bundle branch block | circulatory system | < 1.67 × 10−5 |
| Wide-QRS | 426 | 0.06 | 0.01 | 1.06 | 4809 | 359096 | Cardiac conduction disorders | circulatory system | < 1.67 × 10−6 |

PHEWAS, phenome-wide association studies. PRS, polygenic risk score. OR, odds ratio. Bonferroni corrected P-Value = 1.67 × 10−4.
